# Self-rated health perception bias reveals biological and disease risk heterogeneity

**DOI:** 10.64898/2026.12.16.26369929

**Authors:** Min Shao, Xiao-Min Lin, Ya-Zhuo Kong

## Abstract

Human health decisions rely on how accurately people perceive their bodily state, yet self-rated health (SRH), a subjective appraisal of overall health that predicts mortality beyond clinical diagnoses, often diverges from objective physiology. Overestimating one’s health can obscure emerging pathology, delay preventive behaviour and carry serious clinical consequences. In 309,462 UK Biobank participants, we quantified this bias as a health perception gap (HPG) against disease history and 16 physical measurements, with higher scores indicating greater relative overestimation. Even within excellent SRH, higher HPG predicted substantially elevated risks of all-cause mortality and 32 of 44 representative diseases, particularly chronic obstructive pulmonary disease (COPD) and type 2 diabetes. Combining HPG with SRH consistently improved 15-year disease and mortality prediction compared with SRH alone. Unlike SRH, which tracked depressive symptoms, higher HPG persisted alongside pain and socioeconomic deprivation and varied with lifestyle and activity. Biologically, higher HPG was associated with accelerated proteomic organ ageing in the kidney, pancreas and brain, immune and inflammatory protein enrichment, and structural differences in interoceptive brain regions including the insula and anterior cingulate cortex. Genome-wide analyses identified 50 HPG loci and revealed shared genetic susceptibility across chronic diseases, notably type 2 diabetes, COPD and asthma. Together, these findings show that self-rated health perception bias reveals concealed biological and disease risk heterogeneity within identical health ratings, challenging reliance on reassuring self-assessments and underscoring the importance of aligning perceived health with objective physiological reality for timely prevention.

## Introduction

Individual health behaviours, including medical care seeking, screening participation and lifestyle modification, depend substantially on how accurately people perceive their own physical condition^1,2^. Self-rated health (SRH), a global subjective evaluation integrating perceived symptoms, illness history and daily functioning, consistently predicts mortality independent of clinical diagnoses and conventional risk factors^3–5^. Nevertheless, subjective evaluations often diverge from objective physiological status. Individuals who report the same favourable health rating, including excellent health, can differ substantially in subclinical pathology, biomarker burden and long-term disease risk^6,7^. Because many chronic conditions, such as type 2 diabetes and cardiovascular or respiratory diseases, progress asymptomatically for years before clinical diagnosis^8,9^, overestimating one’s health relative to objective physiology may lower perceived susceptibility, delay preventive behaviour and increase the risk of adverse clinical outcomes^1,2,10,11^.

Discrepancies between perceived and measured health arise in part because subjective ratings reflect everyday functional capacity, positive affect and group-specific comparison standards alongside diagnosed illness^4,12,13^. Preserved daily functioning or adapted reference standards can therefore sustain a reassuring self-assessment even when objective physiological indicators have deteriorated. Previous studies examining discordance between subjective and clinical health have shown that such discrepancies carry prognostic information for mortality and healthcare use^14–17^. However, how relative health overestimation relates to risk across the broad spectrum of incident diseases, particularly among individuals who report favourable or excellent health, and how everyday behavioural and social contexts modify these risks remain incompletely characterised^4,7,13^.

The biological and neural processes accompanying relative health overestimation are similarly unclear. Circulating plasma proteomics and organ-specific ageing models have linked SRH to inflammatory pathways and demonstrated that biological ageing varies across organ systems in relation to distinct clinical outcomes^18–22^. Evaluating systemic proteins and organ age gaps can clarify whether favourable ratings despite poorer physical measurements reflect preserved biology in more perceptible systems alongside unrecognised ageing and immune activation in others. At the neural level, interoceptive models propose that subjective bodily evaluations depend on how cortical and subcortical regions, notably the insula and anterior cingulate cortex, integrate afferent physiological signals with prior expectations^23–25^, suggesting that brain structure and functional connectivity may differ when perceived health diverges from objective status.

Furthermore, whether relative health overestimation has a distinct genetic basis and shares directional relationships with chronic disease susceptibility has not been established. Genome-wide association studies have identified a heritable component of SRH that overlaps genetically with physical and psychiatric traits^26^. Comparing the genetic architecture of relative health overestimation with that of SRH, and assessing shared genetic liability and directional associations through genetic correlation and bidirectional Mendelian randomisation^27,28^, can clarify how inherited variation contributes to subjective–objective health divergence and chronic disease risk.

In 309,462 UK Biobank participants, we examined whether overestimating one’s health relative to objective physiology identifies concealed biological burden and elevated disease risk, even among individuals reporting favourable or excellent health. We quantified this discrepancy from baseline disease history and 16 physical measurements as the health perception gap (HPG), with higher scores indicating greater relative health overestimation (Fig. 1a). We first evaluated prospective associations with incident diseases and all-cause mortality across and within SRH categories, and tested whether combining HPG with SRH improved long-term risk prediction (Fig. 1b). We then characterised the behavioural, psychosocial, proteomic, organ-ageing, neuroimaging and genetic profiles of SRH and HPG, and assessed how everyday lifestyle and social circumstances modified their associations with organ ageing and disease (Fig. 1c,d,e). Together, this study sought to clarify how subjective–objective health divergence reveals biological and prognostic heterogeneity within identical health ratings, and why aligning perceived health with objective physiological assessment is essential for accurate risk awareness and timely prevention.

**Fig. 1.**
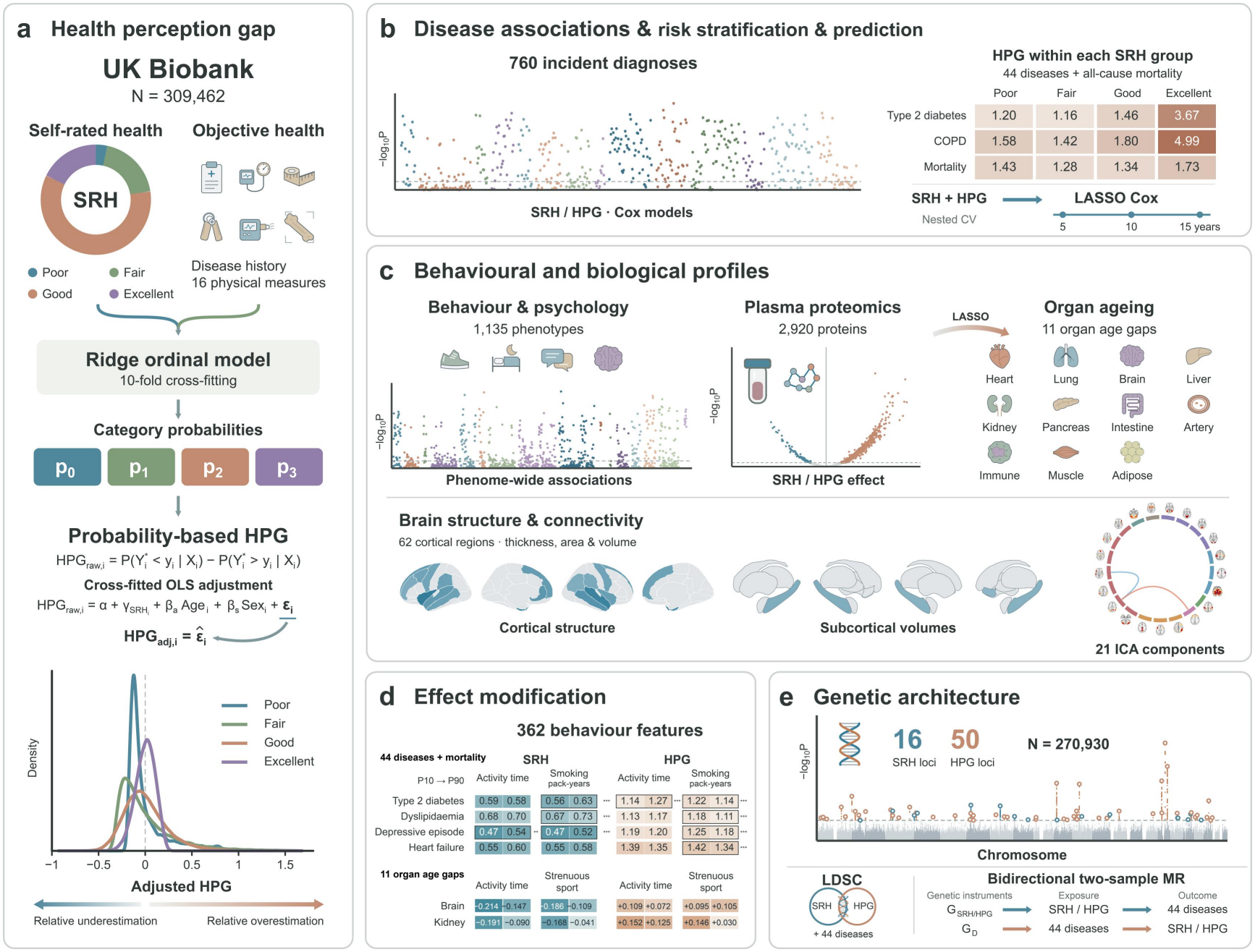
Study overview. **(a)** In 309,462 UK Biobank participants, ten-fold cross-fitted ridge ordinal regression estimated SRH probabilities from disease history and 16 objective physical measures. Cross-fitted linear regression adjusted probability-scale residuals (raw HPG) for SRH category, age and sex. Density curves show adjusted HPG by SRH category; higher values indicate greater relative health overestimation. (Y_i_^*^), modelled SRH; (y_i_), observed SRH; (X_i_), predictors. **(b)** Adjusted Cox analyses of SRH and HPG across 760 incident three-character ICD-10 diagnoses. Stratified HPG associations with 44 representative diseases and all-cause mortality within SRH categories, and nested cross-validation of LASSO Cox models comparing baseline covariates alone or with SRH, HPG or both for 5-, 10- and 15-year risk prediction. **(c)** Associations of SRH and HPG with 1,135 behavioural and psychosocial features, 2,920 plasma proteins, 11 proteomic organ age gaps, structural and functional brain phenotypes. **(d)** Baseline interactions across 362 lifestyle and psychosocial characteristics. **(e)** Genome-wide association analyses identifying 16 SRH and 50 HPG loci, LDSC genetic correlations and bidirectional two-sample Mendelian randomisation across 44 chronic diseases. COPD, chronic obstructive pulmonary disease; GWAS, genome-wide association study; HPG, health perception gap; HR, hazard ratio; ICA, independent component analysis; LASSO, least absolute shrinkage and selection operator; LDSC, linkage disequilibrium score regression; SRH, self-rated health.

## Results

### Health rating level and its correspondence with measured health

We derived HPG in 309,462 UK Biobank participants from clinically recorded baseline disease history, total disease count and 16 objective physical measurements (see Methods). These physical measurements represented four physiological domains, comprising anthropometry and body composition, cardiovascular function, pulmonary function and musculoskeletal status. In ten-fold cross-fitted ridge proportional-odds ordinal regression, out-of-fold predicted SRH correlated moderately with observed SRH (*r* = 0.462), indicating substantial individual divergence between perceived and measured health. Probability-scale residuals^29^ quantified each held-out participant’s observed rating relative to their predicted SRH probability distribution, and subsequent cross-fitted adjustment for SRH category, age and sex produced the standardised HPG score (Fig. 1a; Supplementary Fig. 1a-c). Higher HPG values represent greater relative health overestimation than expected from objective physical health, after accounting for SRH category, age and sex.

### Prospective disease associations of SRH and HPG

The prospective disease scan included 760 ICD-10 three-character diagnoses with at least 200 incident events. Of these, 602 were significantly associated with SRH and 554 with HPG. Across the 14 disease chapters displayed in Fig. 2a,b, all 406 significant SRH associations indicated lower hazards, and all 354 significant HPG associations indicated higher hazards (Supplementary Table 10). In this subset, 340 diagnoses were significantly associated with both measures (Fig. 2d,e). Hazard ratios (HRs) per one-category increase in SRH were 0.493 (95% CI 0.482 to 0.503) for depressive episodes, 0.568 (95% CI 0.552 to 0.585) for heart failure and 0.588 (95% CI 0.574 to 0.603) for chronic kidney disease. The corresponding HRs per standard-deviation increase in HPG were 1.209 (95% CI 1.190 to 1.228), 1.370 (95% CI 1.346 to 1.394) and 1.289 (95% CI 1.269 to 1.309), respectively. Significant associations were enriched in circulatory diseases for both measures: 52 of 54 diagnoses were associated with SRH and 50 of 54 with HPG (Fig. 2c; Supplementary Table 22). These results show that whereas higher overall SRH is broadly protective, overestimating one’s health relative to objective physical status consistently predicts elevated morbidity across major organ systems, particularly cardiovascular disease.

**Fig. 2.**
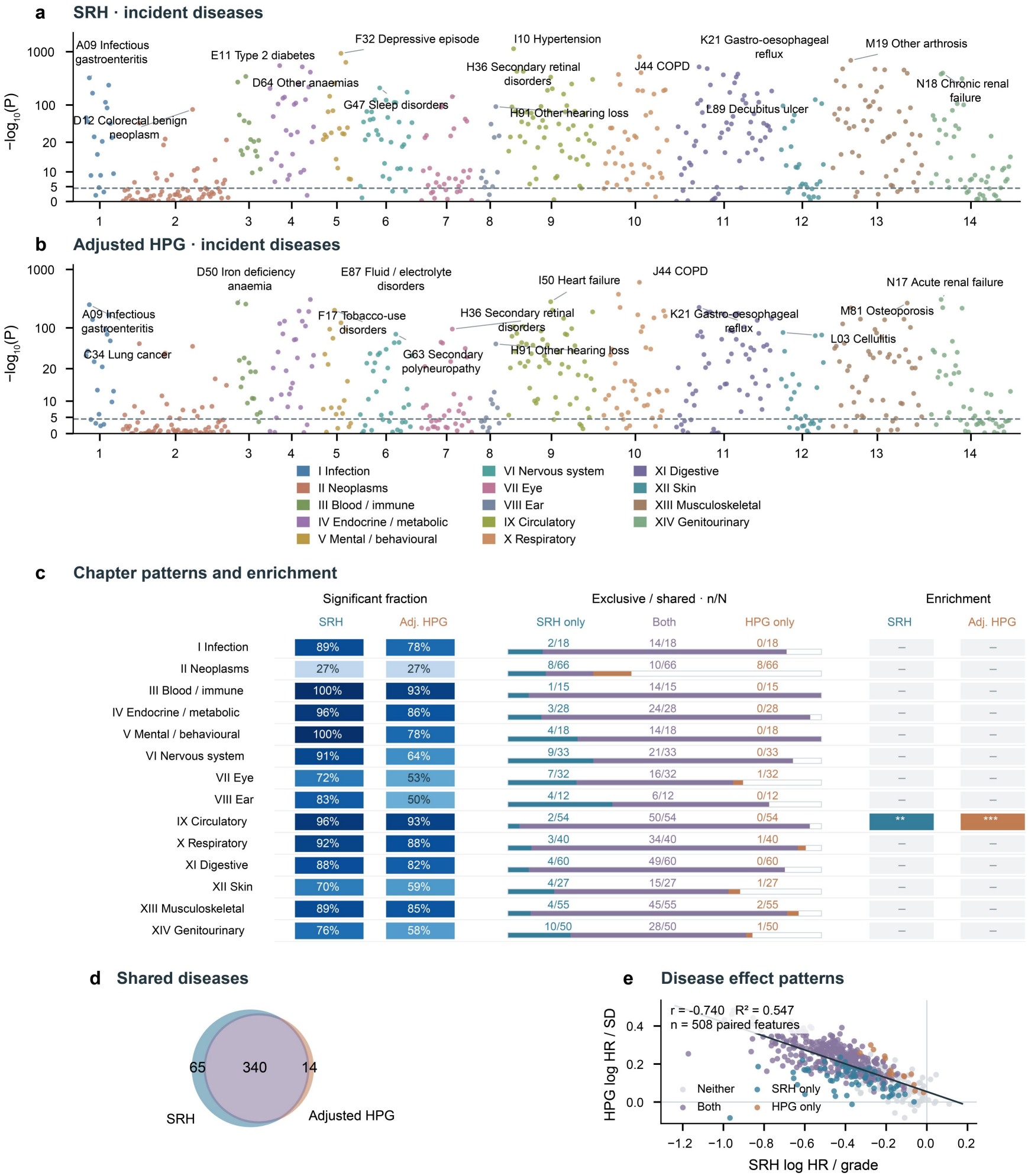
Associations with incident disease. **(a,b)** Adjusted Cox associations of SRH and HPG with incident three-character ICD-10 diagnoses in chapters I–XIV (509 and 508 estimates, respectively). Colours identify chapters; dashed lines indicate the joint Bonferroni threshold across all 760 diagnoses and both measures (1,520 tests). Raw −log_10_(P) values are compressed logarithmically above 20. **(c)** Significant proportions, association membership and hypergeometric enrichment among 508 diagnoses estimable for both measures. Bars and n/N labels use chapter-specific tested totals; white indicates neither measure significant. Enrichment is Bonferroni-corrected across 28 tests: \**P*_adj_ < 0.05, \*\**P*_adj_ < 0.01, \*\*\**P*_adj_ < 0.001; dashes indicate nonsignificance. **(d,e)** Overlap and paired log-hazard ratios for the common set, with a least-squares line, Pearson *r* and R^2^. Effects are per SRH category or full-cohort HPG SD. Model specifications and estimates are in Methods and Supplementary Tables 10 and 22.

### HPG distinguishes future disease risk within the same health rating

Across 45 representative outcomes comprising 44 chronic diseases and all-cause mortality, SRH category significantly modified HPG associations for 30 outcomes, while positive HPG risk associations were present within every SRH category (Fig. 3a). Among participants reporting Excellent SRH, higher HPG was significantly associated with increased incidence of 32 of 44 diseases across all 14 diagnostic chapters as well as all-cause mortality. Within Excellent SRH, HRs for HPG were 4.99 for chronic obstructive pulmonary disease (COPD), 3.67 for type 2 diabetes (95% CI 3.15 to 4.27), 2.23 for acute kidney failure, 2.10 for heart failure, 1.74 for chronic kidney disease and 1.73 for all-cause mortality (95% CI 1.58 to 1.89). Notably, the association between HPG and type 2 diabetes was stronger within Excellent SRH than within Poor SRH (HR = 3.67 versus 1.20; overall interaction *P*_adj_ = 2.68 × 10^−126^; Supplementary Fig. 19; Supplementary Tables 13, 14 and 27–29). Thus, favourable self-assessments do not indicate uniform low risk, as individuals who report excellent health while overestimating their objective physical condition experience substantially elevated risks of major chronic diseases and premature mortality.

**Fig. 3.**
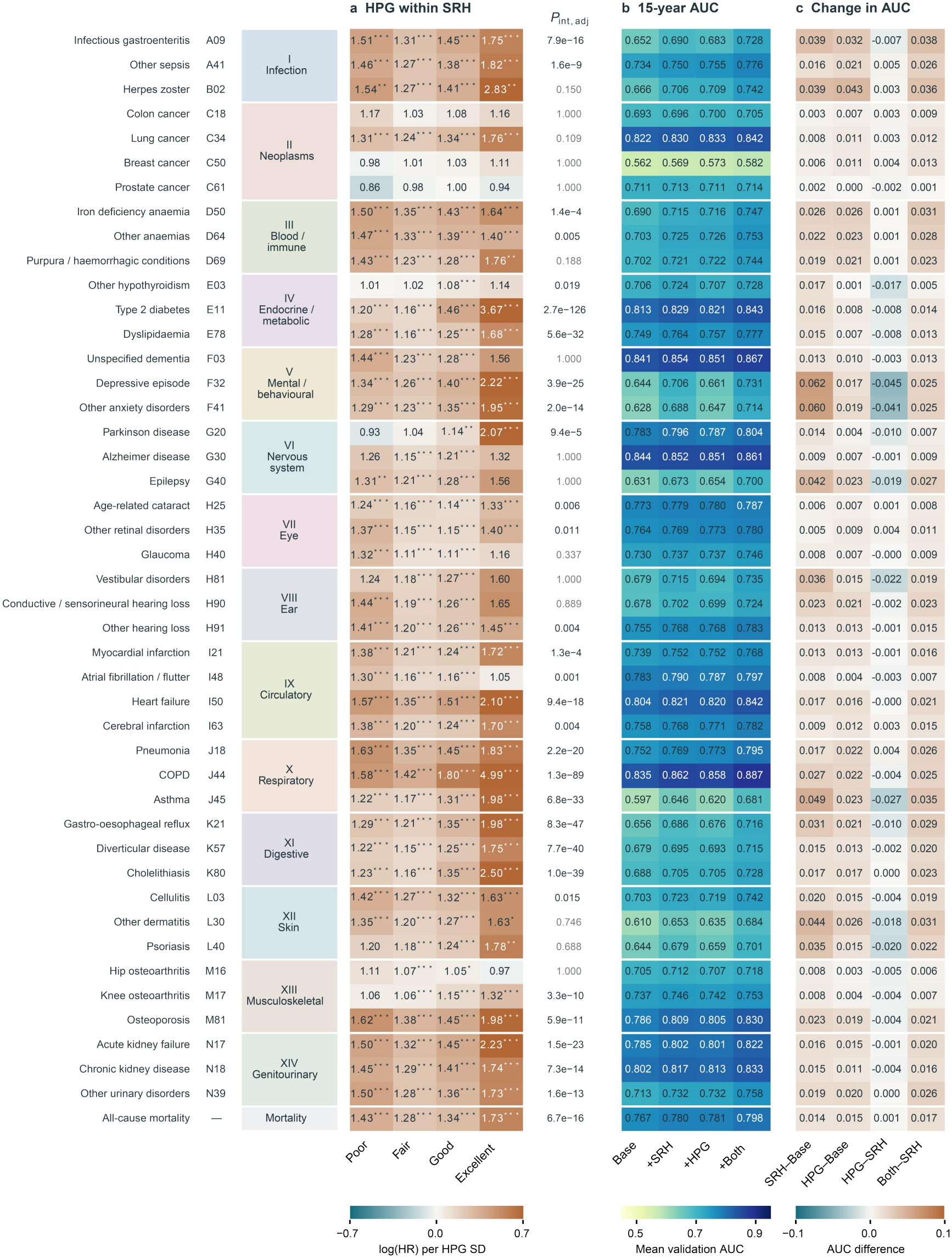
HPG associations within health ratings and disease prediction. Rows show 44 representative diseases and all-cause mortality. **(a)** Conditional HPG hazard ratios within SRH categories from Cox models with categorical SRH, HPG and their interaction, per full-cohort HPG SD. Colours show log(HR). Asterisks indicate significance after Bonferroni correction across 180 conditional estimates: \**P*_adj_ < 0.05, \*\**P*_adj_ < 0.01, \*\*\**P*_adj_ < 0.001. *P*_int,adj_ gives the overall three-degree-of-freedom likelihood-ratio interaction test, corrected across 45 outcomes. Confidence intervals and sample sizes are in Supplementary Fig. 19 and Supplementary Tables 13 and 14. **(b)** Mean held-out 15-year time-dependent AUC for covariates alone, plus SRH, plus HPG or plus both, using matched samples and ten outer folds. **(c)** Mean paired-fold AUC differences for the labelled model comparisons; Both−SRH quantifies the additional prediction from HPG. Five- and ten-year results are in Supplementary Figs. 15 and 16.

### Combining SRH and HPG improves disease prediction

We compared four LASSO Cox models in ten-fold nested cross-validation to evaluate whether adding HPG to SRH and baseline covariates improved long-term risk discrimination across the 44 representative diseases and all-cause mortality. Including HPG alongside SRH and baseline covariates increased mean held-out discrimination for all 44 diseases and all-cause mortality at 5, 10 and 15 years (Fig. 3b,c; Supplementary Figs. 15 and 16; Supplementary Tables 15 and 16). Median increases in time-dependent area under the receiver operating characteristic curve (AUC) widened across follow-up horizons from 0.0107 at 5 years and 0.0116 at 10 years to 0.0195 at 15 years. At 15 years, combined-model AUCs reached 0.843 for type 2 diabetes, 0.887 for COPD and 0.798 for all-cause mortality, compared with 0.829, 0.862 and 0.780, respectively, for models containing SRH and covariates alone. The consistent gain in discrimination across 15 years indicates that HPG captures persistent subclinical disease vulnerability beyond subjective ratings and standard risk factors, supporting the joint use of perceived and objective health measures in long-term risk stratification.

### Behavioural and psychosocial associations of SRH and HPG

Across 1,135 behavioural, psychosocial, symptom and daily-functioning features spanning 16 categories (including pain, mental health and anxiety, sleep, physical activity, subjective well-being, lifestyle habits and socioeconomic conditions), 899 features were significantly associated with SRH and 440 with HPG after Bonferroni correction, with 408 associated with both measures (Fig. 4a-f; Supplementary Tables 1–3 and 21). SRH associations were enriched for pain, anxiety and sleep categories, whereas HPG associations were enriched for physical activity and well-being (Fig. 4c). Higher SRH was strongly associated with lower PHQ-9 depressive symptom scores (*β*= −0.423, 95% CI −0.434 to −0.413), whereas the association for HPG was near zero (*β* = 0.006, 95% CI −0.004 to 0.015). Greater pain intensity and higher Townsend socioeconomic deprivation were associated with lower SRH but higher HPG, whereas physical activity duration showed the opposite pattern. These findings distinguish relative health overestimation from affective distress, showing that higher HPG is largely independent of depressive symptoms and instead co-occurs with socioeconomic disadvantage, somatic pain and lower physical activity.

**Fig. 4.**
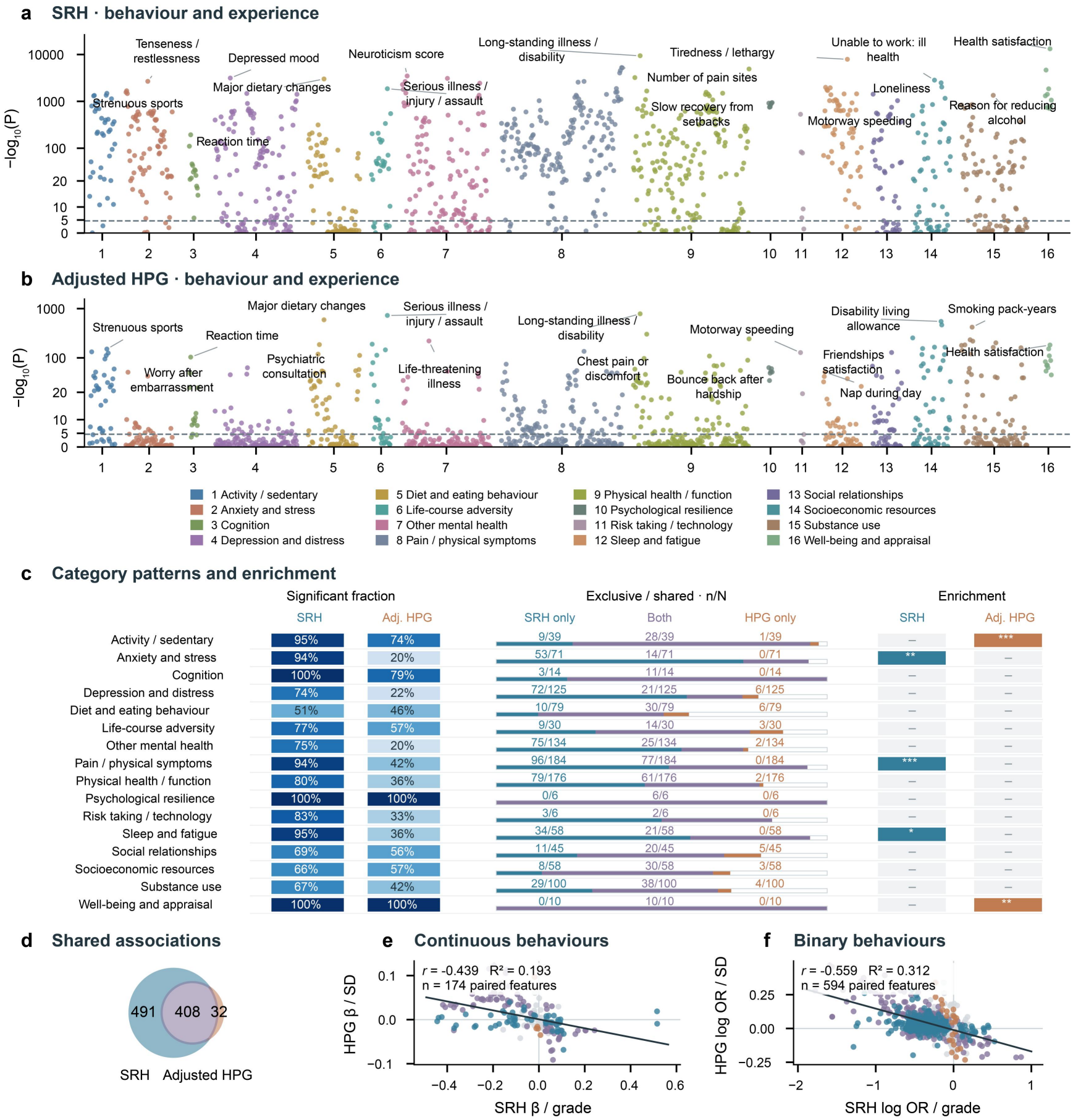
Health perception and lived experience. **(a,b)** Adjusted questionnaire associations for SRH and HPG, coloured by 16 categories. Dashed lines indicate the joint Bonferroni threshold across 1,139 features and both measures (2,278 tests); raw −log_10_(*P*) values are compressed logarithmically above 20. **(c)** Significant proportions, association membership and hypergeometric enrichment among 1,135 features estimable for both measures. Bars and n/N labels use category-specific tested totals; white indicates that neither measure was significant. Enrichment is Bonferroni-corrected across 32 tests: \**P*_adj_ < 0.05, \*\**P*_adj_ < 0.01, \*\*\**P*_adj_ < 0.001; dashes indicate nonsignificance. **(d)** Overlap of significant associations. **(e,f)** Paired standardised-outcome *β* and binary-outcome log odds ratios, with least-squares lines, Pearson r and R^2^. Effects are per SRH category or full-cohort HPG SD. Model specifications and full estimates are in Methods and Supplementary Tables 1–3 and 21.

### Associations of SRH and HPG with plasma protein levels

SRH and HPG were associated with 1,031 and 1,277 of 2,920 plasma proteins, respectively. The 814 proteins associated with both measures all showed opposite directions. Higher SRH was associated with lower GDF15 levels (*β* = −0.229, 95% CI −0.244 to −0.214), and higher HPG with higher levels (*β* = 0.144, 95% CI 0.131 to 0.156); leptin showed the same pattern (Fig. 5a–d; Supplementary Table 4). Signed enrichment analyses of all proteins showed negative enrichment for SRH and positive enrichment for HPG in humoral immune responses, secretory granules, neutrophil degranulation and IL-10 signalling (Supplementary Fig. 4; Supplementary Table 12). Overrepresentation analysis also identified neutrophil degranulation in both protein sets (Fig. 5g,h). EGFR was highly connected in both protein interaction networks, and FN1 and TNF were prominent in the HPG network (Fig. 5i,j; Supplementary Tables 11 and 18). The opposing proteomic profiles across all shared markers indicate that health overestimation coexists with systemic innate immune activation and metabolic-stress signalling despite a favourable subjective health rating.

**Fig. 5.**
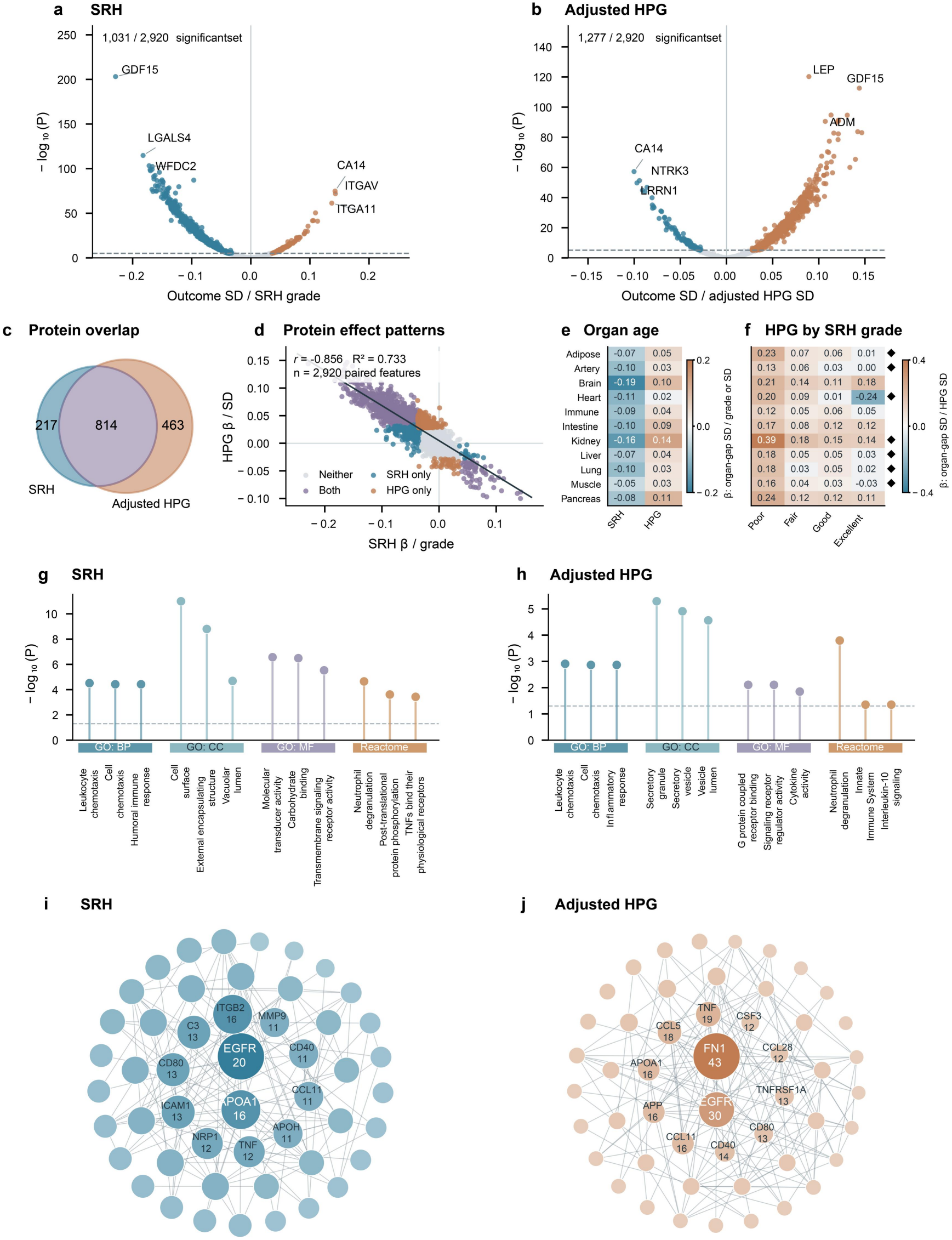
Protein associations and organ age gaps. **(a,b)** SRH and HPG associations with 2,920 plasma proteins in 32,332 participants. Axes show protein-SD coefficients per SRH category or full-cohort HPG SD and raw −log_10_(*P*); dashed lines indicate joint Bonferroni correction across 5,840 tests. **(c,d)** Overlap of significant proteins and paired effects, with a least-squares line, Pearson r and R^2^. **(e,f)** Organ age-gap associations overall and within SRH categories in 27,232 participants. Values are organ-gap SD per SRH category or full-cohort HPG SD; the 44 conditional HPG estimates use Bonferroni correction. **(g,h)** Overrepresentation of significant SRH and HPG protein sets in Gene Ontology biological process, cellular component and molecular function terms and Reactome pathways; dashed lines indicate q = 0.05. **(i,j)** Physical protein-interaction networks showing the 50 highest-degree connected proteins from each significant set. Full estimates, confidence intervals and networks are provided in Supplementary Figs. 2–7 and 17 and Supplementary Tables 4, 6, 11, 12, 17, 18, 23 and 24.

### Associations of SRH and HPG with organ age gaps

Higher SRH was associated with smaller proteomic age gaps in all 11 organs, and higher HPG with larger gaps in 10. For kidney age gap, the coefficients were *β* = −0.16 (95% CI −0.17 to −0.14) for SRH and 0.14 (95% CI 0.12 to 0.15) for HPG (Fig. 5e; Supplementary Table 6). SRH category modified the HPG association in seven organs. Among participants reporting Excellent SRH, higher HPG was associated with larger brain, intestinal, kidney and pancreatic age gaps but a smaller heart age gap. The heart association changed from positive within Poor SRH (*β* = 0.198, 95% CI 0.111 to 0.286) to negative within Excellent SRH (*β* = −0.240, 95% CI −0.297 to −0.183; interaction *P*_adj_ = 2.10 × 10^−26^). Kidney age gaps remained positively associated with HPG across all four categories (Fig. 5f; Supplementary Tables 23 and 24). These organ-specific differences demonstrate that even among individuals who rate their health as excellent, health overestimation is accompanied by accelerated biological ageing in renal, metabolic and neural systems alongside relatively preserved cardiac ageing.

### Associations of SRH and HPG with brain imaging phenotypes

Among 200 structural brain MRI phenotypes, 12 measures were significantly associated with SRH and 40 with HPG (Fig. 6a–h; Supplementary Table 8). The three structural phenotypes associated with both measures, comprising bilateral insular and left rostral anterior cingulate cortical thickness, all showed opposite directions of effect. Higher HPG was associated with greater left insular surface area, lower left insular cortical thickness (*β* = −0.050, 95% CI −0.066 to −0.034) and smaller bilateral hippocampal and right accumbens volumes, whereas higher SRH was associated with greater medial orbitofrontal volume and greater right insular thickness. Among 210 resting-state functional connections, 41 connections were significantly associated with SRH and two with HPG, with no overlapping individual connections between the two sets, although both measures involved distinct connections linking the default-mode network (DMN) with other systems. The strongest SRH association was negative and linked somatomotor and cerebellar components, whereas the two HPG-associated connections linked components spanning default-mode, attention, salience and frontoparietal control networks (Fig. 6i,j; Supplementary Table 9). These neuroimaging findings implicate cortical regions and large-scale networks involved in interoceptive processing and self-referential evaluation in the divergence between perceived and objective health.

**Fig. 6.**
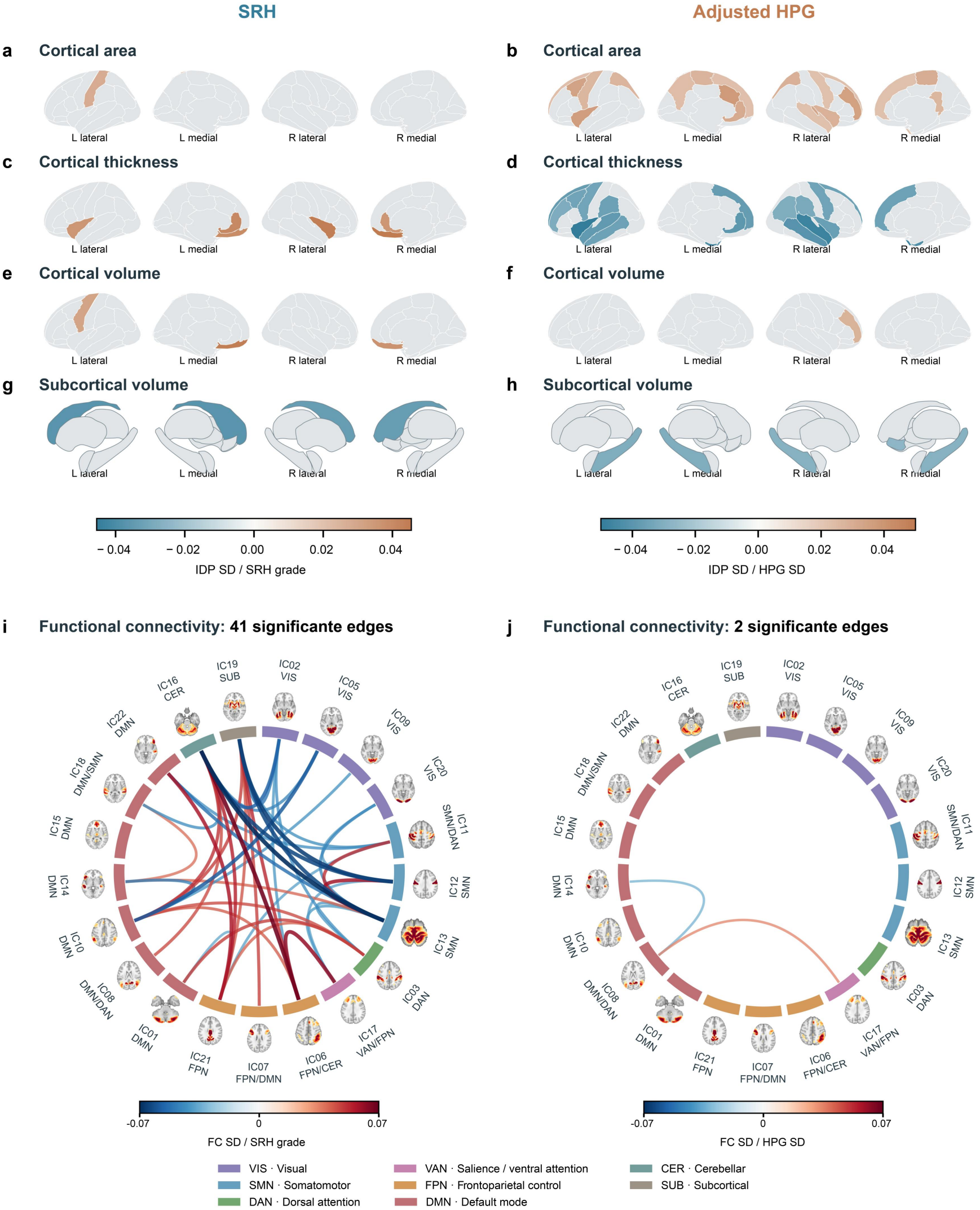
Brain structural and functional associations. SRH and HPG are shown in the left and right columns. **(a–h)** Associations with cortical area (a,b), thickness (c,d), volume (e,f) and subcortical volume (g,h), using DKT/ASEG anatomical mappings. Coloured regions pass joint Bonferroni correction across 200 measures and both health scores; remaining regions are grey. **(i,j)** Significant full-correlation connections among 21 retained ICA components, corrected across 210 edges and both scores. Colours indicate signed *β* in phenotype SD per SRH category or full-cohort HPG SD; edge widths indicate absolute effect size. Ring colours identify spatially matched network annotations: VIS, visual; SMN, somatomotor; DAN, dorsal attention; VAN, salience/ventral attention; FPN, frontoparietal control; DMN, default mode; CER, cerebellar; SUB, subcortical. Full structural maps and ICA spatial documentation are in Supplementary Figs. 8, 9; estimates and mappings are in Supplementary Tables S8,S9 and Source Data.

### Behavioural and psychosocial factors modify organ age and disease associations

Across 362 baseline psychological, behavioural, functional and social features, organ-age analyses identified 52 significant interactions after Bonferroni correction: 31 involving SRH and 21 involving HPG. These interactions spanned 23 features and seven organs, with 38 involving the heart or kidney. Activity-related interactions differed in both association strength and direction. For kidney age gap, the inverse SRH and positive HPG associations were weaker among participants reporting strenuous sport than among those not reporting it (SRH *β* = −0.041 versus −0.168; HPG *β* = 0.030 versus 0.146). For heart age gap, the HPG association changed from positive at the 10th percentile of activity duration (*β* = 0.058, 95% CI 0.034 to 0.082) to negative at the 90th percentile (*β* = −0.037, 95% CI −0.065 to −0.008; interaction *P*_adj_ = 0.00557; Fig. 7a).

**Fig. 7.**
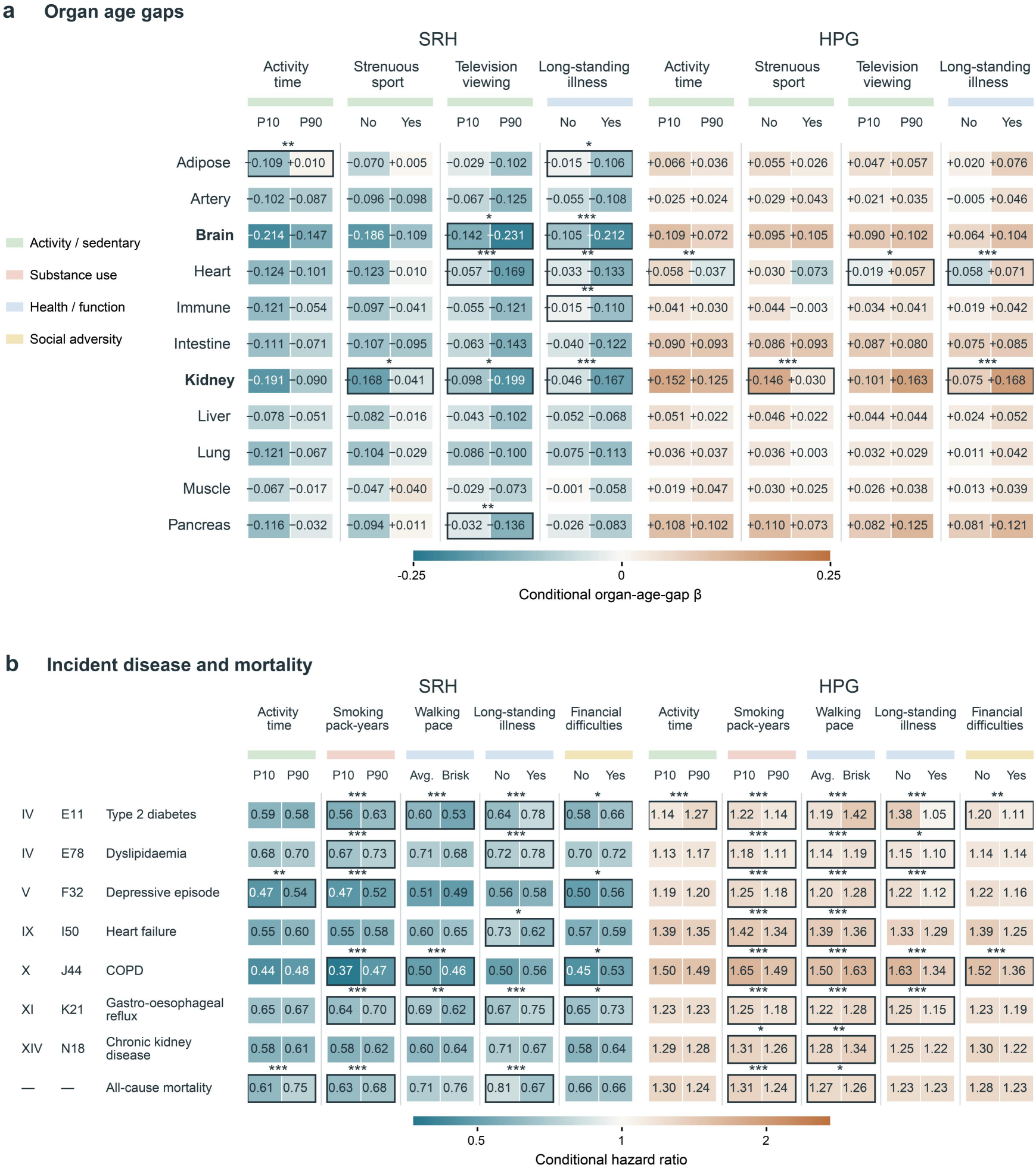
Behavioural and psychosocial modification of organ and disease associations. Conditional SRH and HPG associations with 11 organ age gaps **(a)** and seven selected diseases plus all-cause mortality **(b)** across baseline characteristics. Colours and values show organ-gap SD coefficients (a) or hazard ratios (b), per SRH category or full-cohort HPG SD; disease colours use log(HR). Paired cells compare the fitted sample’s 10th and 90th percentiles for continuous features, No and Yes for binary features, and average versus brisk walking pace. Header colours identify feature domains. Outlines, asterisks and bold values mark significant overall interactions after Bonferroni correction across 7,964 organ or 32,580 disease tests (\**P*_adj_ < 0.05, \*\**P*_adj_ < 0.01, \*\*\**P*_adj_ < 0.001); cell values describe conditional effects. Complete results and complementary conditional contrasts are in Supplementary Figs. 21–24 and Supplementary Tables 30–37.

In prospective disease and mortality interaction analyses, 453 interactions passed Bonferroni correction (187 involving SRH and 266 involving HPG) across 108 features and 29 of 45 outcomes, most frequently involving socioeconomic circumstances, physical function, substance use, pain and physical activity (Fig. 7b; Supplementary Figs. 21–24; Supplementary Tables 30–37). Where interactions were significant for both measures, greater external risk exposure generally weakened both associations. For COPD, conditional SRH HRs changed from 0.374 to 0.474 and HPG HRs decreased from 1.654 to 1.488 between 0 and 29.5 smoking pack-years (HPG interaction *P*_adj_ = 3.86 × 10^-76^). Walking pace showed a contrasting pattern for metabolic risk, with HPG more strongly associated with incident type 2 diabetes among brisk walkers than among steady or average-pace walkers (HR = 1.422 versus 1.190; overall interaction *P*_adj_ = 4.69 × 10^-69^; Fig. 7b). These interaction patterns indicate that the clinical risk associated with health overestimation varies with daily behavioural context and can be particularly pronounced among physically active individuals whose preserved functional capability coexists with unrecognised metabolic susceptibility.

### Genetic architecture, genetic correlations and bidirectional Mendelian randomization of SRH and HPG

To examine the genetic basis of SRH and HPG, we conducted genome-wide association analyses, identifying 16 genomic risk loci for SRH and 50 for HPG (Fig. 8; Supplementary Fig. 25; Supplementary Table 38). Genomic inflation factors (λ) were 1.311 for SRH and 1.415 for HPG, with corresponding linkage disequilibrium score regression (LDSC) intercepts of 1.032 (SE = 0.011) and 1.049 (SE = 0.013). Estimated SNP heritability was 8.8% for SRH and 12.1% for HPG; the genetic correlation between them was negative (*r*_g_ = −0.486; Supplementary Table 40). Through the Functional Mapping and Annotation (FUMA)^30^ platform, we performed gene-based association analyses using Multi-marker Analysis of GenoMic Annotation (MAGMA)^31^. These analyses identified 46 SRH-associated and 124 HPG-associated genes after Bonferroni correction. Tissue-expression analyses showed enrichment in the cerebellum and cerebellar hemisphere for both measures. At the broader tissue level, both measures showed enrichment in the pituitary, and HPG also showed enrichment in the brain (Supplementary Table 39).

**Fig. 8.**
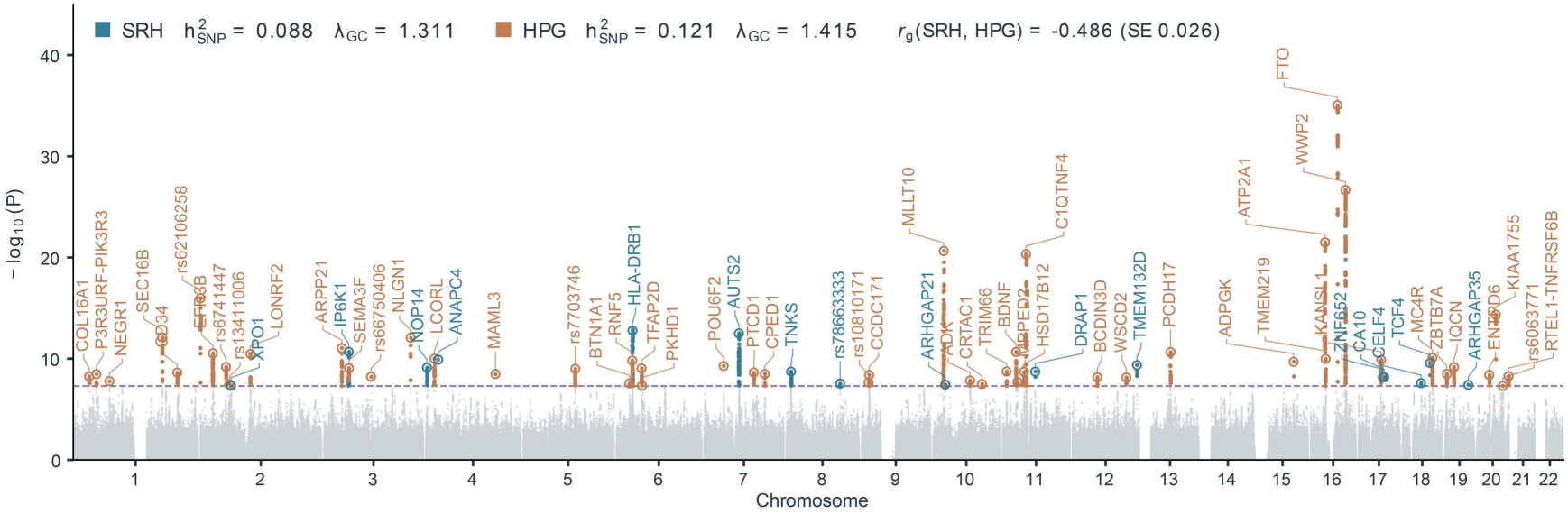
Genetic architecture of SRH and HPG. Overlaid Manhattan plots of SRH and HPG GWAS. Genome-wide significant signals are blue for SRH and orange for HPG; the dashed line marks *P* = 5 × 10^-8^. Each point shows −log_10_(*P*) for the association of an individual SNP with SRH or HPG. Labels identify all 16 SRH and 50 HPG FUMA genomic risk loci using the closest mapped protein-coding gene or, where none was mapped, the representative variant identifier. Open circles mark representative lead variants. SNP heritability and the SRH–HPG genetic correlation were estimated using LDSC; λ_GC_ was calculated from each complete GWAS.

Across 44 FinnGen disease endpoints, 35 SRH–disease and 36 HPG–disease pairs had significant genetic correlations (Supplementary Fig. 26; Supplementary Table 40,41). All 33 diseases associated with both measures had correlations of opposite signs (all FDR-adjusted *P* < 0.05). Correlations were predominantly negative for SRH and positive for HPG; HPG had negative correlations with breast cancer, prostate cancer and Parkinson disease. Genetic correlations with depression and anxiety disorders were −0.440 and −0.427 for SRH, compared with 0.153 and 0.084 for HPG (Supplementary Fig. 26; Supplementary Table 40). In forward MR, higher genetically proxied SRH was associated with lower odds of 17 diseases, and higher genetically proxied HPG with higher odds of 21 (FDR < 0.05). HPG associations included type 2 diabetes (OR = 3.36, 95% CI 2.56 to 4.40), asthma (OR = 2.07, 1.69 to 2.53) and COPD (OR = 2.01, 1.61 to 2.52). Reverse analyses associated disease liability with SRH and HPG for 10 and 13 of 41 evaluable diseases, respectively. All significant reverse SRH associations were negative. For HPG, 12 estimates were positive and one, for Parkinson disease, was negative. Six diseases had significant associations with HPG in both directions, including type 2 diabetes and asthma (Supplementary Fig. 26; Supplementary Table 41). Together, these genetic analyses demonstrate that health overestimation is a heritable, brain-enriched trait that shares substantial genetic liability and bidirectional relationships with major chronic diseases, independent of the affective genetic profile characteristic of SRH.

## Discussion

Accurate perception of one’s physical state informs everyday preventive decisions and healthcare engagement, yet subjective health ratings frequently diverge from objective physiology^3–6^. In more than 300,000 UK Biobank participants, quantifying relative health overestimation through the health perception gap (HPG) revealed substantial biological and prognostic heterogeneity among individuals reporting identical self-rated health (SRH). Even among participants rating their health as excellent, higher HPG predicted markedly elevated incidence of major chronic diseases and all-cause mortality, while combining HPG with SRH consistently improved 15-year risk prediction. Across behavioural, proteomic, organ-ageing, neuroimaging and genetic analyses, higher HPG tracked systemic immune activation, accelerated renal, metabolic and neural ageing, structural differences in interoceptive brain regions and shared genetic susceptibility with chronic disease. Together, these findings establish relative health overestimation as a clinically consequential phenotype and highlight the importance of aligning perceived health with objective physiological assessment for timely prevention.

In clinical practice and population health research, favourable or excellent self-ratings are widely interpreted as reassuring indicators of low disease risk. Our prospective findings challenge this assumption by showing that subjective reassurance conceals pronounced prognostic divergence within every SRH category, with the steepest relative risk gradients often occurring among individuals who rate their health as excellent, particularly for COPD, type 2 diabetes, heart failure and chronic kidney disease. This pattern is consistent with the prolonged preclinical course of cardiometabolic, respiratory and renal disorders, in which progressive physiological dysfunction develops for years with minimal symptom disruption^8,9^. Building on earlier studies of discordance between subjective and clinical health^6,14–17^, referencing ordinal SRH against baseline disease history and multidimensional physical measures via probability-scale residuals^29^ captures this preclinical divergence continuously within each rating level. Because unrecognised physiological compromise accumulates gradually before clinical diagnosis, integrating HPG with SRH produced progressively larger gains in risk discrimination up to 15 years, reinforcing the value of combining complementary subjective and objective health information^32,33^. Explaining how substantial long-term morbidity risk can coexist with reassuring self-ratings requires examining the everyday behavioural contexts, internal biological states and neural processes that shape health appraisal.

At the behavioural and psychosocial level, our findings show how everyday functioning and social context allow favourable health appraisals to persist despite underlying physical burden. Consistent with conceptual models in which accessible symptoms and mood dominate global health evaluations^4,13,34^, poorer SRH closely tracked depressive symptoms, anxiety, pain and sleep disturbance. By contrast, HPG was largely independent of depressive symptoms, yet higher HPG co-occurred with greater pain intensity, socioeconomic deprivation and shorter activity duration. Variation in comparison standards, diagnostic awareness and psychological adaptation to chronic adversity can lead individuals to evaluate their health favourably relative to substantial physical morbidity^7,12,35,36^, within social environments that simultaneously promote inflammation and mortality risk^37–39^. Contextual interactions further demonstrated that everyday physical capability shapes the clinical expression of health overestimation; whereas heavy smoking weakened HPG associations with COPD, brisk walking strengthened the association between HPG and incident type 2 diabetes, and higher physical activity reversed the association with cardiac ageing. Preserved functional vigour or adaptation to chronic circumstances can therefore sustain reassuring self-assessments, raising the question of whether such appraisals reflect underlying biological resilience or coexist with unrecognised internal pathology.

Circulating proteomic and organ-ageing profiles resolved this question by demonstrating that health overestimation accompanies systemic physiological stress and selective organ ageing rather than biological resilience. Across proteins associated with both measures, SRH and HPG showed consistently opposite effects, extending prior links between SRH, inflammatory biomarkers and cardiovascular proteins^18,40–42^ to opposing enrichment in humoral immunity, secretory granules, neutrophil degranulation and IL-10 signalling. Experimental studies implicate neutrophil elastase, TNF signalling, neutrophil extracellular traps and NLRP3 activation in insulin resistance and atherogenesis^43–46^, hypoxia-induced degranulation and EDA-isoform fibronectin in airway and pulmonary injury^47,48^, and IL-10 pathways in macrophage metabolic control and mucosal homeostasis^49,50^, providing molecular pathways congruent with the elevated cardiometabolic and respiratory risks observed for HPG. Consistent with multiorgan ageing frameworks^19–22,51^, higher HPG also tracked broader proteomic organ ageing overall and persistent renal, pancreatic, intestinal and brain ageing within Excellent SRH, whereas its association with cardiac ageing reversed from positive in Poor SRH to negative in Excellent SRH. Thus, preserved cardiovascular function may support everyday exertional capacity and favourable ratings while less perceptible renal, metabolic and neural ageing advances. Moreover, opposing associations with GDF15, which signals metabolic and inflammatory stress via brainstem GFRAL receptors^52–54^, and leptin, which links immune status to central neural regulation^55–57^, point directly to altered peripheral-to-central communication of bodily state.

Whether peripheral inflammatory, metabolic and organ-specific changes influence conscious health ratings depends on how afferent bodily signals are integrated within the brain. Predictive-processing models propose that perceived bodily states emerge from comparing ascending visceral signals with prior expectations^23^ across interoceptive and allostatic networks centred on the insula and anterior cingulate cortex^24,25,58^. In agreement with this neurobiological framework, SRH and HPG showed opposing associations with bilateral insular and left rostral anterior cingulate cortical thickness, alongside HPG-specific differences in insular surface area and hippocampal and accumbens volumes. Separable genetic determinants of cortical area and thickness^59^, together with fronto-insular involvement in switching between default-mode and executive networks^60^, accord with our observation of broader structural correlates and selective default-mode, salience, attention and control connectivity for HPG. Because objective interoceptive accuracy, subjective bodily sensibility and metacognitive evaluation are dissociable^61^, variation in these central circuits helps explain how internal physiological deterioration can fail to register in global self-assessments.

Genome-wide analyses indicate that these convergent behavioural, physiological and neural differences are partly rooted in inherited biology and share directional pathways with chronic disease. Extending previous genetic studies of SRH^26^, HPG exhibited higher SNP heritability, substantially more genomic risk loci, a negative genetic correlation with SRH and opposite genetic correlations across shared chronic diseases^27^. Mirroring our phenotypic observations, SRH showed strong negative genetic overlap with depression and anxiety, whereas HPG showed stronger positive genetic correlations with type 2 diabetes, heart failure and COPD, confirming at the genetic level that somatic perception bias is distinct from affective distress. Gene-expression enrichment in cerebellar, pituitary and brain tissues^31^ likewise converges with our proteomic and neuroimaging evidence to implicate central neuroendocrine and interoceptive regulation in relative health appraisal^25^.

Furthermore, bidirectional Mendelian randomisation^28^ linked genetically proxied HPG to elevated odds across multiple chronic diseases and identified bidirectional positive associations for conditions including type 2 diabetes and asthma. Inherited cardiometabolic or respiratory susceptibility and miscalibrated bodily appraisal may therefore mutually reinforce long-term disease risk rather than acting through a purely unidirectional pathway.

Because health overestimation reflects a persistent, biologically embedded vulnerability that obscures emerging morbidity even among outwardly healthy individuals, accurate self-perception of health has direct implications for clinical and public-health prevention. Overestimating one’s health relative to objective physiology parallels unrealistic optimism, which lowers perceived susceptibility and reduces engagement in screening and preventive behaviours^2,10,11^, whereas experimental meta-analyses show that calibrating risk appraisals strengthens preventive intentions and behaviour^1^. Randomised trials establish that timely lifestyle modification and smoking cessation substantially reduce diabetes incidence and mortality^62,63^, and clinical trials delivering comprehensible physiological feedback, such as spirometric lung age or ultrasound visualisation of asymptomatic atherosclerosis, demonstrate that aligning perceived risk with objective clinical status promotes sustained behavioural change and cardiovascular risk reduction^64,65^. Evaluating SRH together with objective physical measurements via HPG can identify individuals whose reassuring self-assessments conceal elevated cardiometabolic, respiratory or renal vulnerability, enabling personalised risk communication and earlier preventive intervention.

Several considerations should guide future research aimed at extending these clinical and mechanistic insights. Because our primary analyses focused on UK Biobank participants of White ancestry, validation across diverse ancestral, cultural and healthcare settings is needed to evaluate generalisability across populations with differing health-appraisal norms. In addition, HPG was assessed at baseline; longitudinal repeated measurements of subjective ratings, physical status and circulating biomarkers will clarify how perception bias evolves with ageing or diagnosis and whether interventions that narrow subjective–objective discrepancies reduce subsequent disease incidence. Finally, functional characterisation of HPG-associated loci, direct experimental measures of interoception and examination of covariate-conditioning effects in genetic models^66^ will further resolve the biological mechanisms linking bodily perception to chronic disease susceptibility.

## Conclusion

Overestimating one’s health relative to objective physiology is a heritable, biologically distinct phenotype that conceals accelerated organ ageing and substantially elevated risks of chronic disease and mortality within identical self-rated health categories, including excellent health. Combining HPG with SRH consistently improves long-term disease and mortality prediction beyond subjective ratings alone. Integrating perceived health with objective physiological assessment can expose unrecognised preventive needs and highlights the importance of accurate health self-perception for timely risk communication and precision prevention.

## Methods

### Study population

We analysed baseline assessments and linked health records from UK Biobank, a population-based prospective cohort^67^. The sample comprised 309,462 participants with eligible baseline self-rated health (SRH), ascertainable diagnostic timing and complete health perception gap (HPG) predictors. We integrated hospital diagnoses, questionnaires, plasma molecular measurements and brain imaging. Each modality-specific analysis included participants with the required measurements. UK Biobank received ethical approval from the North West Multi-Centre Research Ethics Committee (REC reference 11/NW/0382; renewed 16/NW/0274 and 21/NW/0157), and all participants provided electronic informed consent at recruitment. This study was conducted under UK Biobank application number 71901, and FinnGen analyses used publicly available summary-level data requiring no additional ethical approval.

### Machine-learning development of the health perception gap

Baseline SRH (UK Biobank Field 2178) was coded Poor = 0, Fair = 1, Good = 2 and Excellent = 3. Predictors included age, sex, disease history, disease count and 16 physical measurements: body mass index (BMI), waist circumference, systolic and diastolic blood pressure, left- and right-hand grip strength, forced expiratory volume in one second (FEV1), forced vital capacity (FVC), pulse rate, body-fat percentage, height, waist-to-hip ratio, appendicular fat-free mass index, peak expiratory flow, FEV1/FVC and heel bone mineral density. Disease history was represented by three-character International Classification of Diseases, tenth revision (ICD-10) indicators for diagnoses recorded on or before baseline. Disease count was calculated before diagnosis indicators were filtered by frequency. Blood biomarkers and behavioural questionnaire features were reserved for downstream association analyses.

We fitted ridge proportional-odds logistic regression models using ten-fold cross-fitting stratified by SRH category. Within each training fold, continuous predictors were standardised using the training-set means and standard deviations (SDs). Diagnosis indicators were retained if at least 200 training participants had the diagnosis. Sex and diagnosis indicators were unscaled. The objective function was the mean negative log-likelihood plus 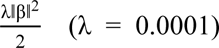, with unpenalised ordered thresholds. For each held-out participant, the four predicted category probabilities were used to calculate a probability-weighted mean SRH for comparison with the observed rating.

Raw HPG was defined using a probability-scale residual^29^:

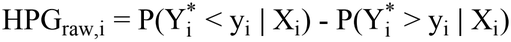

where y_i_ denotes observed SRH and 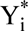 follows the out-of-fold predicted SRH distribution conditional on the participant’s predictors X_i_. Positive values indicate a more favourable observed rating than the measured-health reference.

We then split each original held-out fold into five subfolds jointly stratified by SRH and sex. Ordinary least-squares models fitted in four subfolds predicted raw HPG in the remaining subfold from SRH-category indicators, sex and age centred at 55 years. Adjusted HPG was calculated by subtracting this predicted conditional mean from the raw score, so each participant was held out of both fitted stages. Scores were standardised using the full-cohort mean and sample SD. Higher values indicated more favourable appraisals after adjustment for SRH category, age and sex. Calibration and discrimination were assessed using out-of-fold predictions and an additional five-fold partition of the same cohort.

### Phenome-wide associations with behavioural and psychosocial characteristics

Questionnaire features were curated using field-specific rules for valid, refused, uncertain and missing responses, accounting for questionnaire branching. Multiselect items used all response arrays, and symptom totals required all constituent items. Of 1,187 curated features, 1,139 had at least 500 observations and formed the planned testing family. The common comparison set comprised 1,135 features estimable for both health measures across 16 categories.

We fitted separate SRH and HPG models with a common covariate set: age, sex, Townsend deprivation index, BMI, sleep duration, physical activity, smoking, alcohol use and education. Continuous outcomes were standardised within their analysis samples and analysed using linear regression with heteroskedasticity-consistent HC3 covariance estimates. Binary and nominal outcomes were analysed using logistic and multinomial logistic regression, respectively, with likelihood-ratio tests for the health measure. Models required at least 500 participants and ten observations per outcome category. Associations were expressed per one-category increase in SRH or one full-cohort SD increase in HPG. Category enrichment was assessed using one-sided hypergeometric tests with the common comparison set as the background.

### Plasma proteomic and other molecular associations

Plasma proteins were measured using Olink Explore proximity extension assays in the UK Biobank Pharma Proteomics Project and provided as log_2_ normalised protein expression (NPX)^68^. Missing expression values were imputed using the Python package miceforest. For each protein, predictors were proteins missing in no more than 30% of participants; we generated one imputed dataset using up to five iterations and otherwise default parameters. Separate HC3 linear regressions related SRH and HPG to 2,920 proteins in 32,332 participants, adjusting for the common covariates. We applied the same framework to 249 metabolites and 65 routine blood biomarkers. Molecular outcomes were standardised to mean zero and SD one within their available analysis samples. We used significant protein sets and paired effect estimates to assess overlap and directional correspondence between SRH and HPG.

### Protein pathway enrichment and interaction networks

Overrepresentation analyses examined the full sets of SRH- and HPG-associated proteins separately, including shared proteins. We also examined shared and measure-specific sets. Gene Ontology biological process, cellular component and molecular function categories, Reactome pathways and KEGG MEDICUS pathways were evaluated separately. The background comprised database-annotated tested proteins, and gene sets containing 5–500 background proteins were retained. For ranked enrichment across all measured proteins, we used regression coefficients divided by their HC3 standard errors, the multilevel implementation of fgsea and gene sets containing 10–500 proteins. Physical interaction networks were constructed from human STRING version 12 interactions with scores ≥700 and included only the corresponding significant proteins. Degrees were calculated within each complete network. The main figures displayed induced subgraphs of the 50 highest-degree connected proteins.

### Proteomic organ age and its associations with health appraisal

Proteomic ages were obtained using the Olink-based organ-ageing framework^21^, which predicts chronological age from organ-enriched protein panels using LASSO regression. The 11 measures covered adipose tissue, artery, brain, heart, immune system, intestine, kidney, liver, lung, muscle and pancreas. Organ age gaps were calculated as predicted organ age minus chronological age and standardised within the analysis sample. Separate HC3 linear regressions examined SRH and HPG associations with these gaps in 27,232 participants, adjusting for the common covariates.

### Structural and functional brain associations

Structural analyses included 200 phenotypes in 31,324–31,325 participants: 62 measures each of cortical surface area, thickness and volume, and 14 subcortical volumes. Separate HC3 linear regressions related SRH and HPG to standardised outcomes. Models adjusted for the common covariates, with age at imaging replacing baseline age, and for intracranial volume, baseline-to-imaging interval, scanner position and imaging centre. Functional analyses included 29,061 participants and used the same regression framework for 210 full-correlation connections among 21 retained components of the 25-component independent component analysis solution. These models adjusted for age and BMI at imaging, the remaining common covariates, total grey-matter volume, resting-state head motion, scanner position, imaging centre and baseline-to-imaging interval. Functional network labels were assigned from the retained components’ spatial maps.

### Prospective phenome-wide associations with incident disease

Incident disease was defined as the first post-baseline three-character ICD-10 hospital diagnosis recorded by the individual’s censoring date. Disease-specific risk sets excluded participants diagnosed on or before baseline. Follow-up continued from baseline until the event, death, recorded loss to follow-up or 31 October 2022, whichever occurred first. Death was treated as censoring for nonfatal outcomes.

We fitted separate sex-stratified Cox models for SRH and HPG across 760 diagnoses with at least 200 incident events. Models adjusted for the remaining common covariates and used the Efron method to handle ties. Wald tests used model-based standard errors. Proportional hazards were assessed using Schoenfeld residuals with a Kaplan–Meier time transformation. For nonfatal outcomes, models yielded cause-specific hazard ratios per SRH category or full-cohort HPG SD.

The main disease-system comparisons covered ICD-10 chapters I–XIV. One-sided hypergeometric tests assessed chapter-level enrichment, using diagnoses estimable for both measures within these chapters as the background. Subsequent interaction and prediction analyses included 44 incident diseases spanning all 14 chapters and all-cause mortality. Breast and prostate cancer analyses used sex-specific risk sets.

### Organ ageing and disease risk within self-rated health categories

Models included four-category SRH, continuous HPG and their interaction, using the corresponding organ and disease regression frameworks and covariates. Variation across SRH categories was assessed using three-degree-of-freedom HC3 Wald tests for organ age gaps and likelihood-ratio tests for disease outcomes. Linear contrasts estimated HPG associations within Poor, Fair, Good and Excellent SRH, retaining the full-cohort HPG SD as the unit. Complementary models used numeric SRH centred at Good and a one-degree-of-freedom SRH-by-HPG interaction. We also estimated SRH associations within full-cohort HPG tertiles. Analyses required at least 500 participants and, for disease outcomes, 20 events.

### Behavioural and psychosocial modification of organ-age and disease associations

For each of 362 eligible baseline psychological, behavioural, functional and social characteristics, models included SRH or HPG, the characteristic, their interaction and the relevant covariates. Continuous characteristics were standardised across valid baseline observations; categorical characteristics used the most frequent category as the reference. We analysed organ age gaps using HC3 linear regression and disease outcomes using sex-stratified Cox regression. Models required at least 500 participants, 30 per category and within-category variation in the health measure. Disease models also required at least 200 events, ten events per category and ten events per model parameter. Omnibus Wald tests jointly assessed interactions for multicategory characteristics. Conditional SRH or HPG associations were estimated at the 10th, 50th and 90th percentiles of continuous characteristics in the model sample, or at each category. Complementary contrasts estimated characteristic–outcome associations at each SRH grade or at HPG values of −1, 0 and +1 SD. Both sets of estimates used linear contrasts and the full covariance matrix from the same fitted model, with pointwise 95% confidence intervals. Signed contrasts compared the 90th with the 10th percentile or specified category pairs. Disease estimates were exponentiated to hazard ratios, with changes expressed on the log-hazard scale.

### Genome-wide association analyses

GWAS included 270,930 UK Biobank participants of White British genetic ancestry (Field 22006) with SRH, HPG, genotype data and complete covariates. Models adjusted for genetic sex, baseline age and the first 20 genetic principal components. REGENIE generated leave-one-chromosome-out predictions using ridge regression with fivefold cross-validation, followed by additive association testing^69^. Variants were required to have a minor allele frequency (MAF) ≥0.01, missingness ≤ 0.01 and Hardy–Weinberg equilibrium *P* ≥ 10^-6^. Minimum minor allele counts were 100 in stage 1 and 20 in stage 2. Stage 2 tested 4,043,097 biallelic autosomal SNPs per phenotype, retaining variant-specific sample sizes. Genome-wide significance was set at *P* < 5 × 10^-8^.

### Locus annotation and tissue expression analyses

FUMA^30^ used the 1000 Genomes Phase 3 European linkage disequilibrium (LD) reference to define independent significant SNPs (R^2^ < 0.6) and lead SNPs (R^2^ < 0.1). Associated regions within 250 kb were merged into risk loci, and variants were positionally mapped to protein-coding genes within 10 kb. GWAS used genome build GRCh38; FUMA annotations used GRCh37. MAGMA^31^ 1.10 tested 18,020 genes using SNPs within gene boundaries, excluding the MHC from gene and tissue analyses. One-sided tissue gene-property tests assessed positive associations between gene-association strength and GTEx v8 log_2_-transformed mean expression across 54 specific tissues and 30 general tissue groups^70^. These tests adjusted for mean expression across tissues and standard gene-level covariates. Bonferroni correction was applied per phenotype across genes and separately within each tissue panel.

### SNP heritability and genetic correlations

Univariate LD score regression estimated observed-scale SNP heritability^71^, and bivariate regression estimated the SRH–HPG correlation and correlations with 44 FinnGen release 13 disease endpoints^27,72^. Endpoints were matched to the representative ICD-10 diagnoses, using clinically related endpoints where necessary (Supplementary Table 40). Mortality summary statistics were unavailable.

Allele-harmonised HapMap3 summary statistics were analysed using European LD scores (GRCh38), excluding chromosome 6:25–34 Mb. All intercepts were freely estimated. Disease sample sizes were the sum of cases and controls. FDR correction was applied jointly across the 88 SRH/HPG–disease tests.

### Bidirectional Mendelian randomization

Two-sample MR assessed bidirectional associations of SRH and HPG with the 44 FinnGen endpoints^28^. Instruments were selected independently of genetic-correlation results at *P*< 5 × 10^-8^, MAF ≥0.01 and *F*>10, then clumped at *R*^2^ < 0.001 within 10 Mb using the 1000 Genomes Phase 3 European reference. Alleles were harmonised using frequencies to resolve palindromic SNPs. Incompatible or unresolved variants were excluded, and missing variants were not proxied. Primary estimates used multiplicative random-effects inverse-variance weighting with ≥ 2 instruments and Wald ratios with one. For ≥ 3 instruments, sensitivity analyses included MR-Egger, weighted-median and leave-one-out analyses^73,74^. Cochran’s Q and the MR-Egger intercept assessed heterogeneity and directional pleiotropy where estimable. Additional analyses excluded the MHC or all palindromic variants. Forward estimates were ORs per SRH category or full-cohort HPG SD. Reverse estimates were changes in SRH categories or HPG SD per doubling of genetically predicted disease odds, with estimates and SEs multiplied by ln(2). FDR correction covered 176 planned directional tests, with unavailable estimates flagged (Supplementary Table 41).

### Incremental prediction of incident disease and mortality

We compared four LASSO Cox models for 44 incident diseases and all-cause mortality: baseline covariates alone, or with SRH, HPG or both. Models used identical endpoint-specific risk sets and ten matched outer cross-validation folds stratified by event status and sex. Within each training set, five-fold cross-validation stratified by event status selected the penalty that minimised cross-validated deviance in glmnet^75^. All coefficients were penalised, sex was entered as a predictor, and the previously constructed HPG remained fixed throughout Cox cross-validation.

Held-out risk scores were evaluated at 5, 10 and 15 years using cumulative/dynamic time-dependent areas under the receiver operating characteristic curve (AUCs) with marginal inverse-probability-of-censoring weighting^76^. Performance was summarised as the mean and SD across outer folds. Model differences were calculated within matched test folds and then averaged. HPG’s incremental value was measured by the AUC difference between the combined model and the covariates-plus-SRH model.

### Statistical analysis

Association and interaction tests were two-sided. Bonferroni correction was applied within analysis families: jointly across SRH and HPG for main associations, and across all planned tests for baseline interaction scans. Behavioural-category and disease-chapter enrichment also used Bonferroni correction. Protein functional enrichment used the Benjamini–Hochberg false discovery rate, separately by health measure, protein set and database. Significance thresholds were adjusted *P* < 0.05 or q < 0.05, and estimates are reported with 95% confidence intervals.

### Data availability and code availability

UK Biobank data are available to approved researchers through https://www.ukbiobank.ac.uk/. FinnGen^72^ release 13 disease GWAS summary statistics are available through https://www.finngen.fi/en/. Analyses used Python 3.12.3 and R 4.5.3. Data processing used pandas 3.0.6 and data.table 1.18.6.1; HPG modelling and cross-validation used NumPy 2.5.3, SciPy 1.18.1 and scikit-learn 1.9.1. Association and interaction analyses used SciPy, nnet 7.3-21 and survival 3.8-12, and prediction used glmnet 5.0 and timeROC 0.4.1. Enrichment analyses used fgsea 1.36.2, with msigdbr 26.1.1 providing GO and KEGG MEDICUS gene sets. Protein networks used STRING 12.0 and NetworkX 3.7, and figures were produced using Matplotlib 3.11.2. Genetic analyses used PLINK for variant quality control and LD clumping, REGENIE 4.1.3 for genome-wide association, FUMA for locus annotation, MAGMA 1.10 for gene-based and tissue expression analyses, LDSC 3.0.1 for SNP heritability and genetic correlations, and TwoSampleMR 0.7.14 for bidirectional Mendelian randomisation.

## Acknowledgements

We want to acknowledge the participants and investigators of the UK Biobank (application number: 71901) and FinnGen studies. We are grateful to all authors and institutions that made gene expression, cortical annotations, and GWAS summary-level data publicly available.

## Contributors

Min Shao designed the study; Min Shao performed data analysis. The original draft was written by Min Shao; Ya-Zhuo Kong and Xiao-Min Lin performing review and editing. All authors reviewed and accepted the final draft of the manuscript.

## Declaration of interests

The authors have no conflicts of interest to declare.

## Funding

No funding.

## Notes

### Competing Interest Statement

The authors have declared no competing interest.

### Author Declarations

UK Biobank received ethical approval from the North West Multi-Centre Research Ethics Committee (REC reference 11/NW/0382; renewed 16/NW/0274 and 21/NW/0157), and all participants provided electronic informed consent at recruitment.

