## Supplemental Figures for "Self-rated health perception bias reveals biological and disease risk heterogeneity"

### Supplementary Figures: Fig. S1. – Fig. S26.

### Catalog


Supplementary Fig. S1. SRH prediction and adjusted HPG. ... 2
Supplementary Fig. S2. Directional protein enrichment across Gene Ontology. ... 3
Supplementary Fig. S3. Directional Reactome and KEGG enrichment. ... 4
Supplementary Fig. S4. Representative protein enrichment curves. ... 5
Supplementary Fig. S5. Complete physical protein interaction networks. ... 6
Supplementary Fig. S6. Functional enrichment of complete significant protein sets. ... 7
Supplementary Fig. S7. KEGG enrichment of complete significant protein sets. ... 8
Supplementary Fig. S8. Unmasked brain structure associations. ... 9
Supplementary Fig. S9. Spatial maps of retained functional components. ... 10
Supplementary Fig. S10. Metabolite associations with SRH and HPG. ... 11
Supplementary Fig. S11. Blood biomarker associations with SRH and HPG. ... 12
Supplementary Fig. S12. Interaction networks of phenotype-specific proteins. ... 13
Supplementary Fig. S13. Biological process and cellular component enrichment of disjoint protein sets. ... 14
Supplementary Fig. S14. Molecular function and Reactome enrichment of disjoint protein sets. ... 15
Supplementary Fig. S15. Ten-year disease risk prediction. ... 16
Supplementary Fig. S16. Five-year disease risk prediction. ... 17
Supplementary Fig. S17. HPG associations with organ age gaps within SRH categories. ... 18
Supplementary Fig. S18. SRH associations with organ age gaps within HPG tertiles. ... 19
Supplementary Fig. S19. HPG associations with incident disease within SRH categories. ... 20
Supplementary Fig. S20. SRH associations with incident disease within HPG tertiles. ... 21
Supplementary Fig. S21. Organ-age associations across behavioural context. ... 22
Supplementary Fig. S22. Disease associations across behavioural context. ... 24
Supplementary Fig. S23. Behaviour–organ associations across SRH and HPG levels. ... 41
Supplementary Fig. S24. Behaviour–disease associations across SRH and HPG levels. ... 43
Supplementary Fig. S25. Genetic associations of SRH and HPG. ... 60
Supplementary Fig. S26. Genetic correlations and bidirectional Mendelian randomization. ... 61

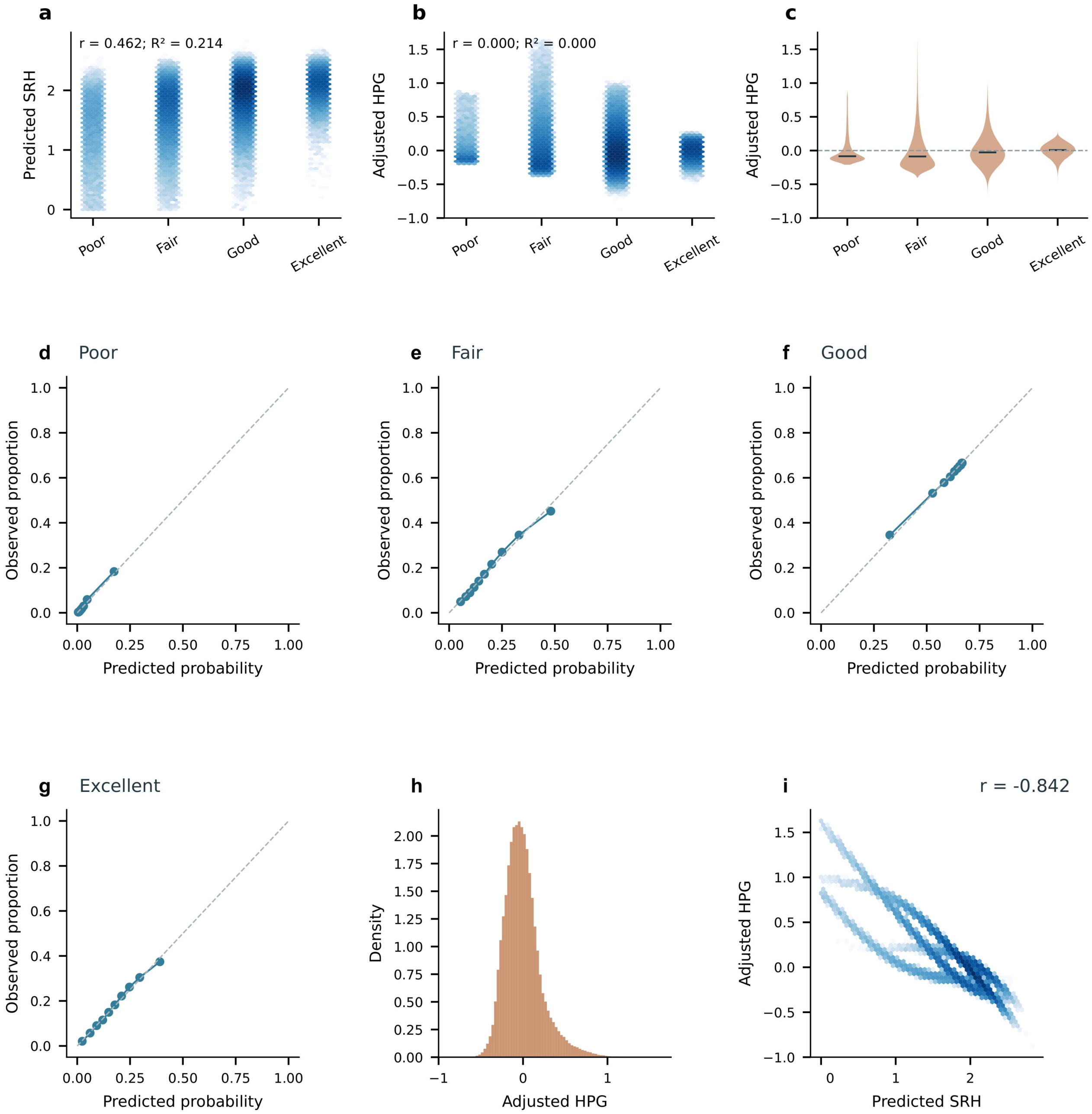


**Supplementary Fig. S1. SRH prediction and adjusted HPG.**
**a,b**, Observed self-rated health (SRH) versus out-of-fold predicted SRH (a) and adjusted health perception gap (HPG; b) in 309,462 participants. Hexagon colour represents participant density; Pearson $r$ and $R^2$ use unjittered SRH. **c**, Adjusted HPG distributions by SRH category; horizontal marks denote medians. **d–g**, Calibration for Poor, Fair, Good and Excellent SRH. Points show mean predicted probabilities and observed frequencies within probability deciles; dashed lines indicate ideal calibration. **h**, Adjusted HPG density histogram. **i**, Predicted SRH versus adjusted HPG; hexagon colour represents log counts.

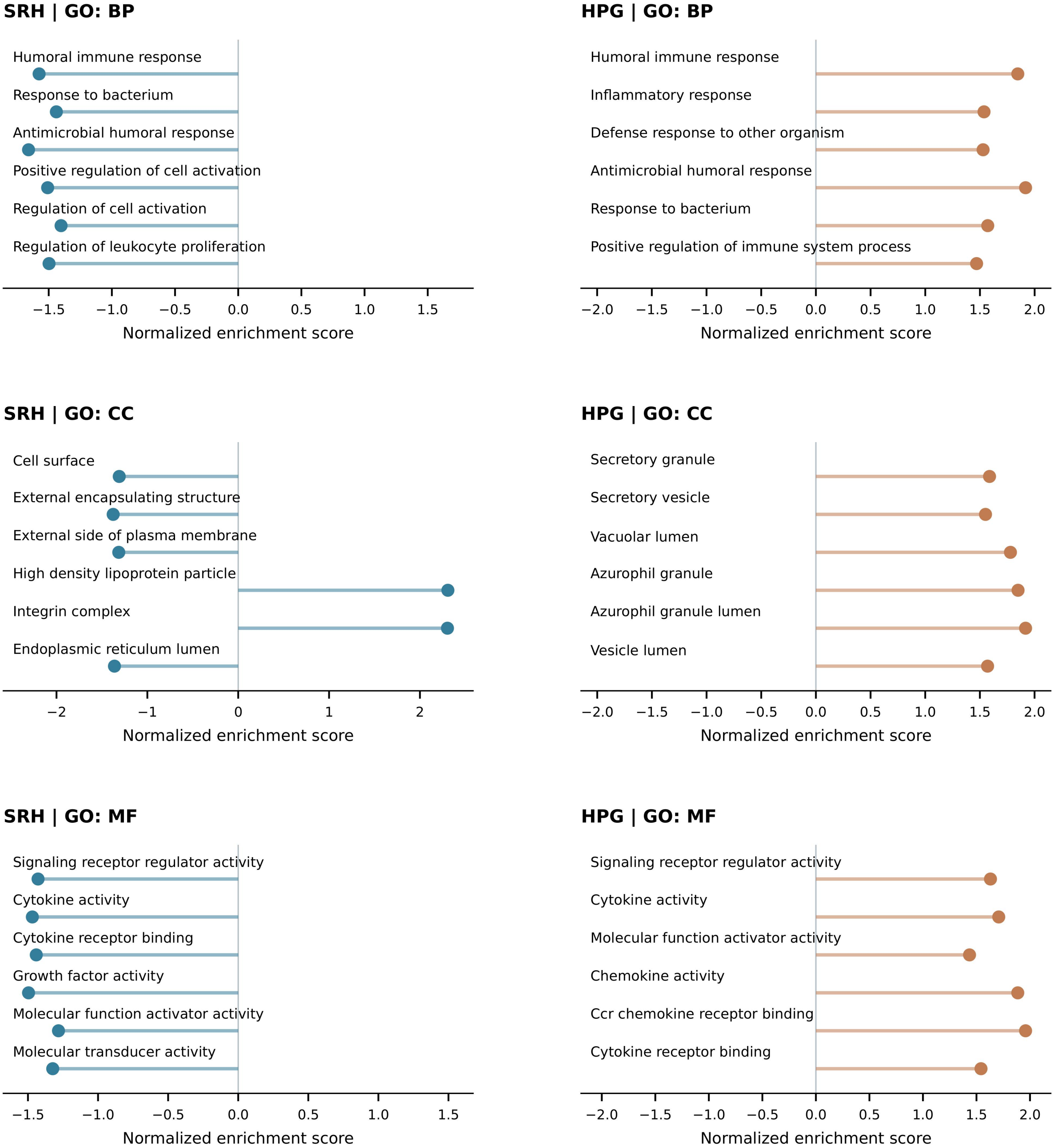


**Supplementary Fig. S2. Directional protein enrichment across Gene Ontology.**
Rows show Gene Ontology biological process, cellular component and molecular function; columns show SRH and HPG. Proteins were ranked by signed $\beta$/SE. Points show normalized enrichment scores (NES), with stems extending from zero. Positive and negative NES indicate enrichment toward positive and negative protein associations. Up to six terms with within-phenotype, within-database Benjamini–Hochberg FDR $< 0.05$ are shown per panel.

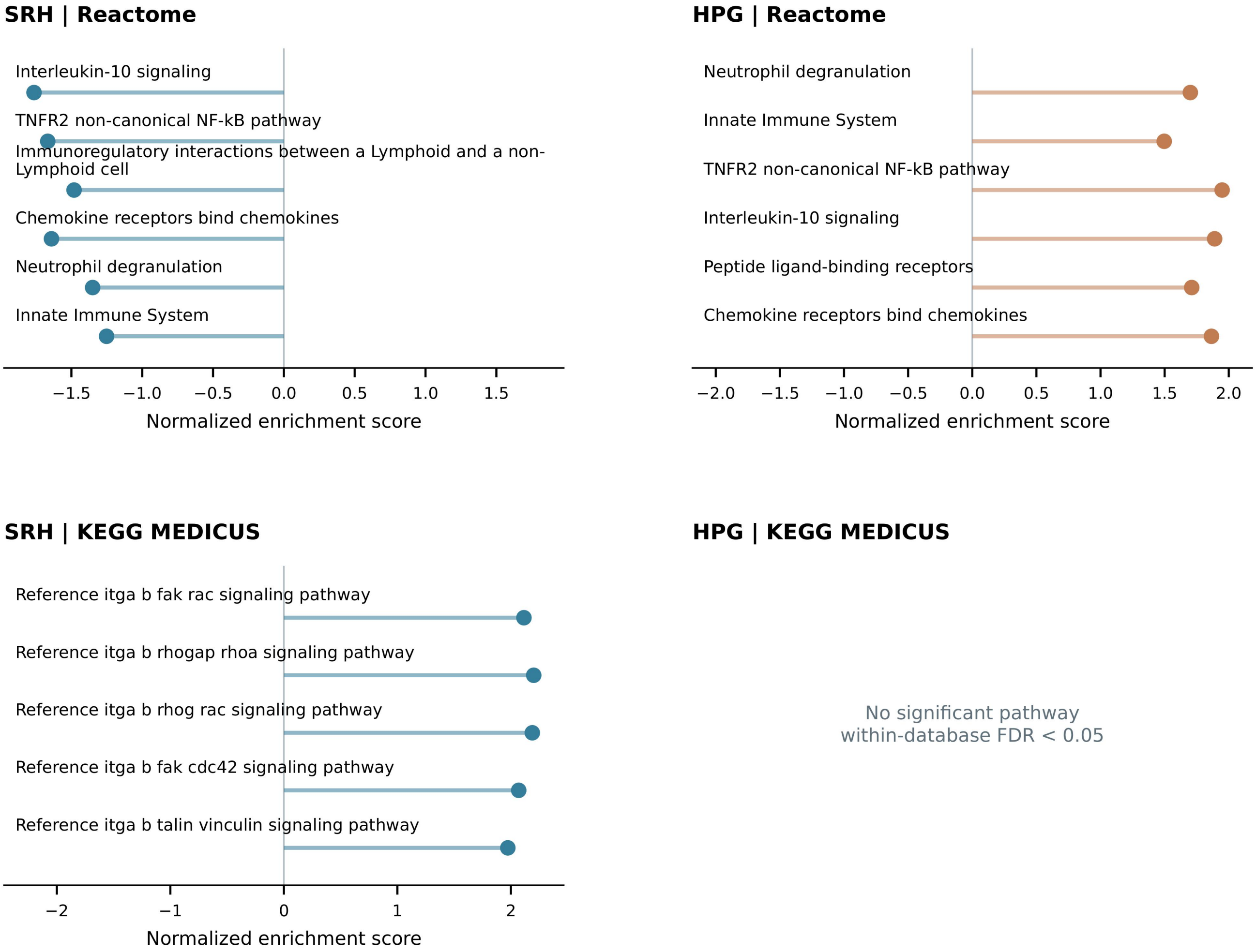


**Supplementary Fig. S3. Directional Reactome and KEGG enrichment.**
Rows show Reactome and KEGG MEDICUS; columns show SRH and HPG. Proteins were ranked by signed $\beta$/SE. Points and stems show normalized enrichment scores (NES); their sign identifies enrichment toward positive or negative protein associations. Up to six terms with within-phenotype, within-database FDR < 0.05 are shown. No KEGG term met this threshold for HPG.

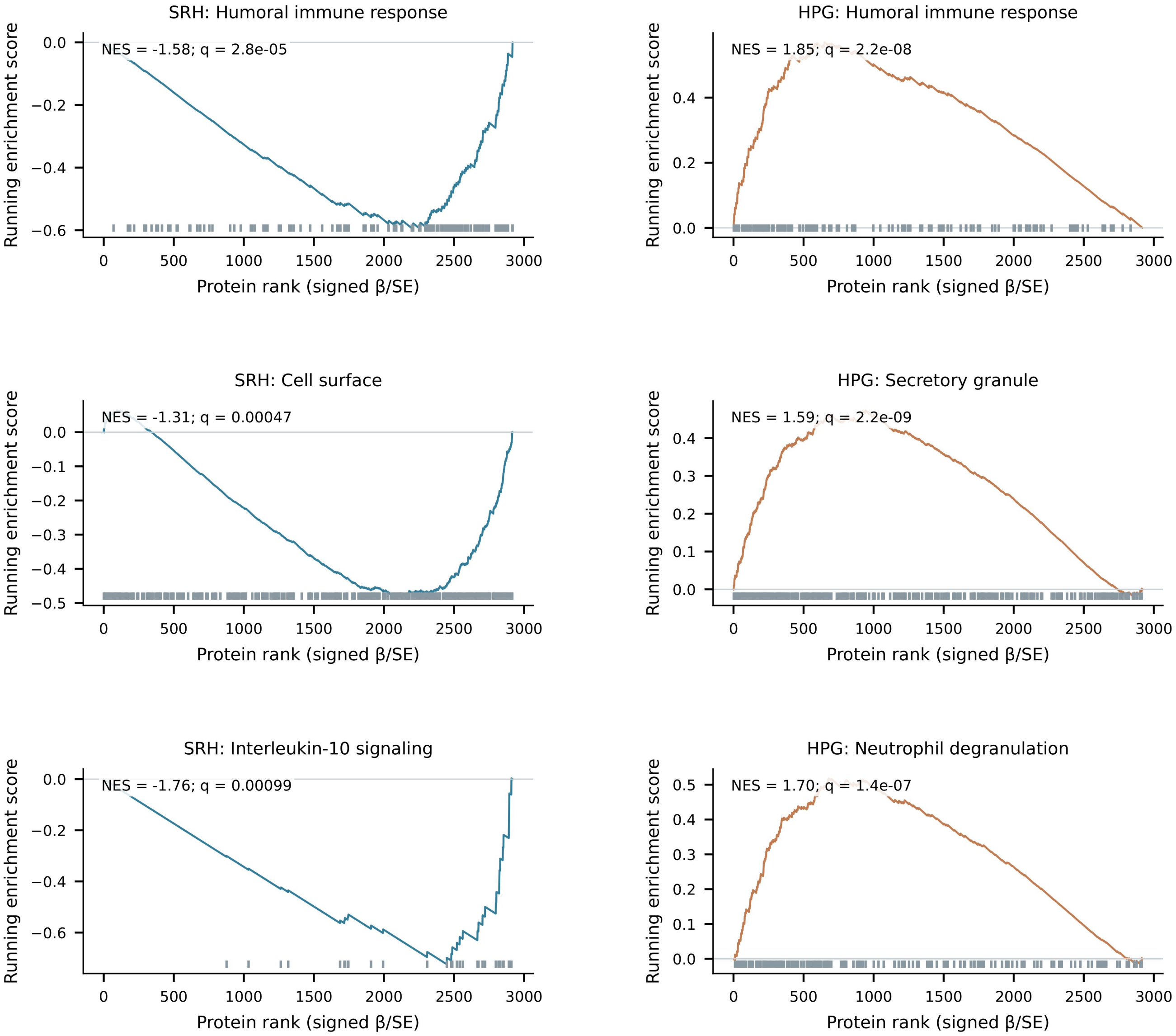


**Supplementary Fig. S4. Representative protein enrichment curves.**
Columns show SRH and HPG; rows show representative Gene Ontology biological process, cellular component and Reactome terms. Curves show weighted running enrichment scores across proteins ranked by signed $\beta$/SE; ticks mark pathway members. NES denotes normalized enrichment score and $q$ the within-phenotype, within-database FDR. Blue and orange indicate SRH and HPG.

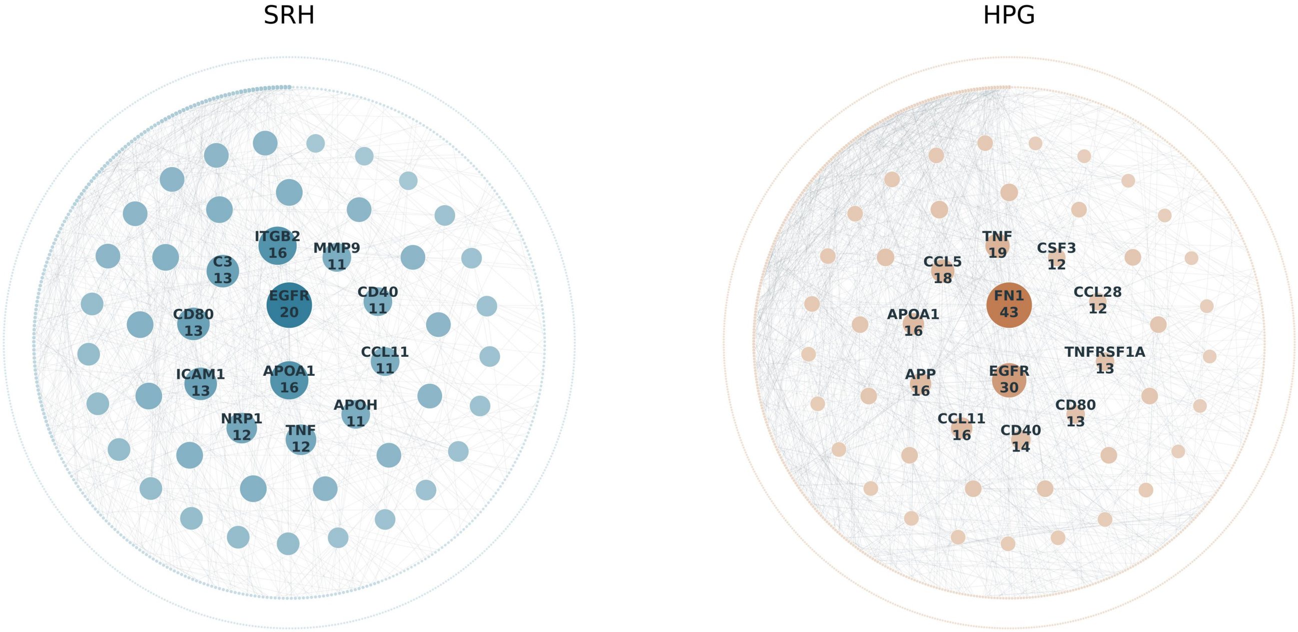


**Supplementary Fig. S5. Complete physical protein interaction networks.**
Networks show the complete significant SRH and HPG protein sets. Edges represent STRING v12 physical interactions with confidence score ≥700; no external proteins were added. Node size, colour intensity and ring placement reflect complete-network degree. The 12 highest-degree nodes are labelled with their gene symbol and degree; unconnected proteins occupy the outer ring.

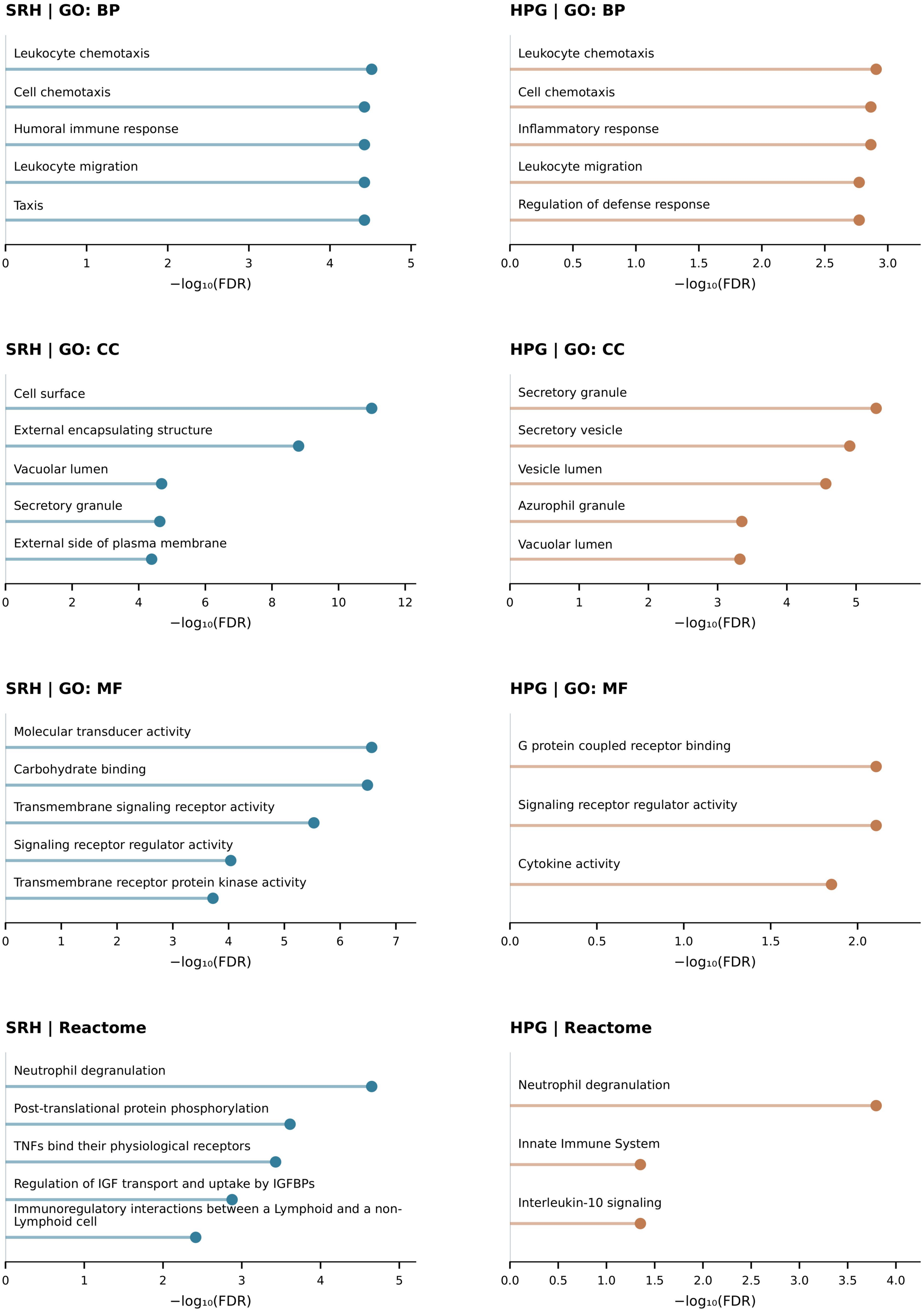


**Supplementary Fig. S6. Functional enrichment of complete significant protein sets.**
Rows show Gene Ontology biological process, cellular component, molecular function and Reactome; columns show SRH and HPG. Points show $-\log_{10}$(FDR) for up to five terms per panel passing within-set, within-database FDR $< 0.05$. Enrichment uses one-sided hypergeometric tests against successfully tested, database-annotated proteins.

**SRH | KEGG MEDICUS**

No significant pathway
within-database FDR < 0.05

**HPG | KEGG MEDICUS**

No significant pathway
within-database FDR < 0.05

**Supplementary Fig. S7. KEGG enrichment of complete significant protein sets.**
Panels show KEGG MEDICUS over-representation analyses of the complete significant SRH and HPG protein sets. Neither set contained a pathway passing within-set, within-database FDR < 0.05. Tests used successfully tested, database-annotated proteins as the background.

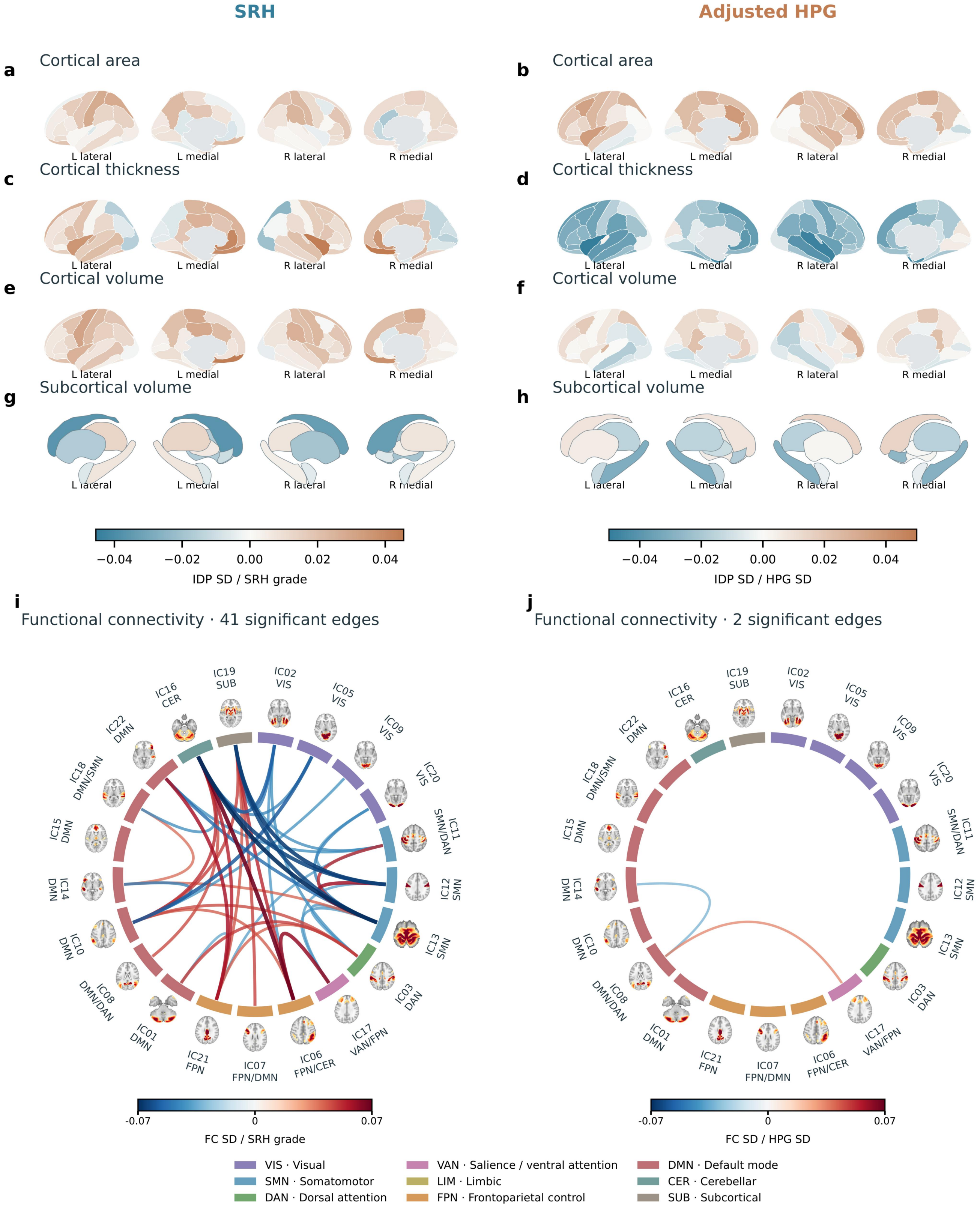


**Supplementary Fig. S8. Unmasked brain structure associations.**
SRH and HPG occupy the left and right columns. Structural maps show all estimable coefficients for cortical area, thickness, volume and subcortical volume, without significance masking. Colours represent outcome-SD change per SRH category or HPG SD. Chord diagrams retain connections passing joint Bonferroni correction across 210 edges and both measures; edge colour and width indicate signed and absolute effects. Ring colours identify the labelled functional networks.

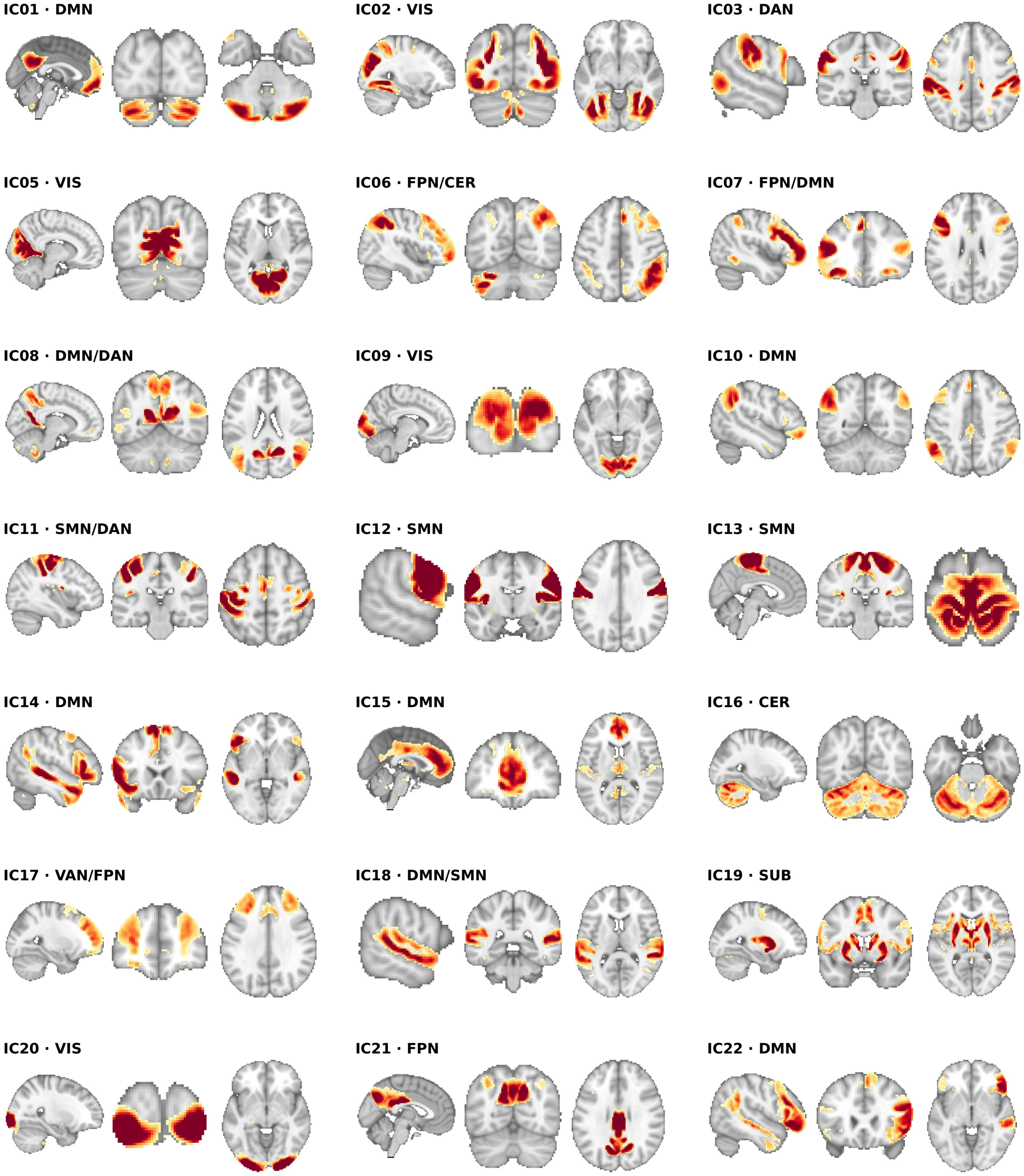


**Supplementary Fig. S9. Spatial maps of retained functional components.**
Maps show the 21 retained components from the 25-dimensional ICA solution, labelled by their original indices. Positive component maps use a common display threshold of 5 and maximum of 15 over a skull-stripped MNI template. Network labels indicate spatial atlas matches; composite labels denote components spanning multiple networks.

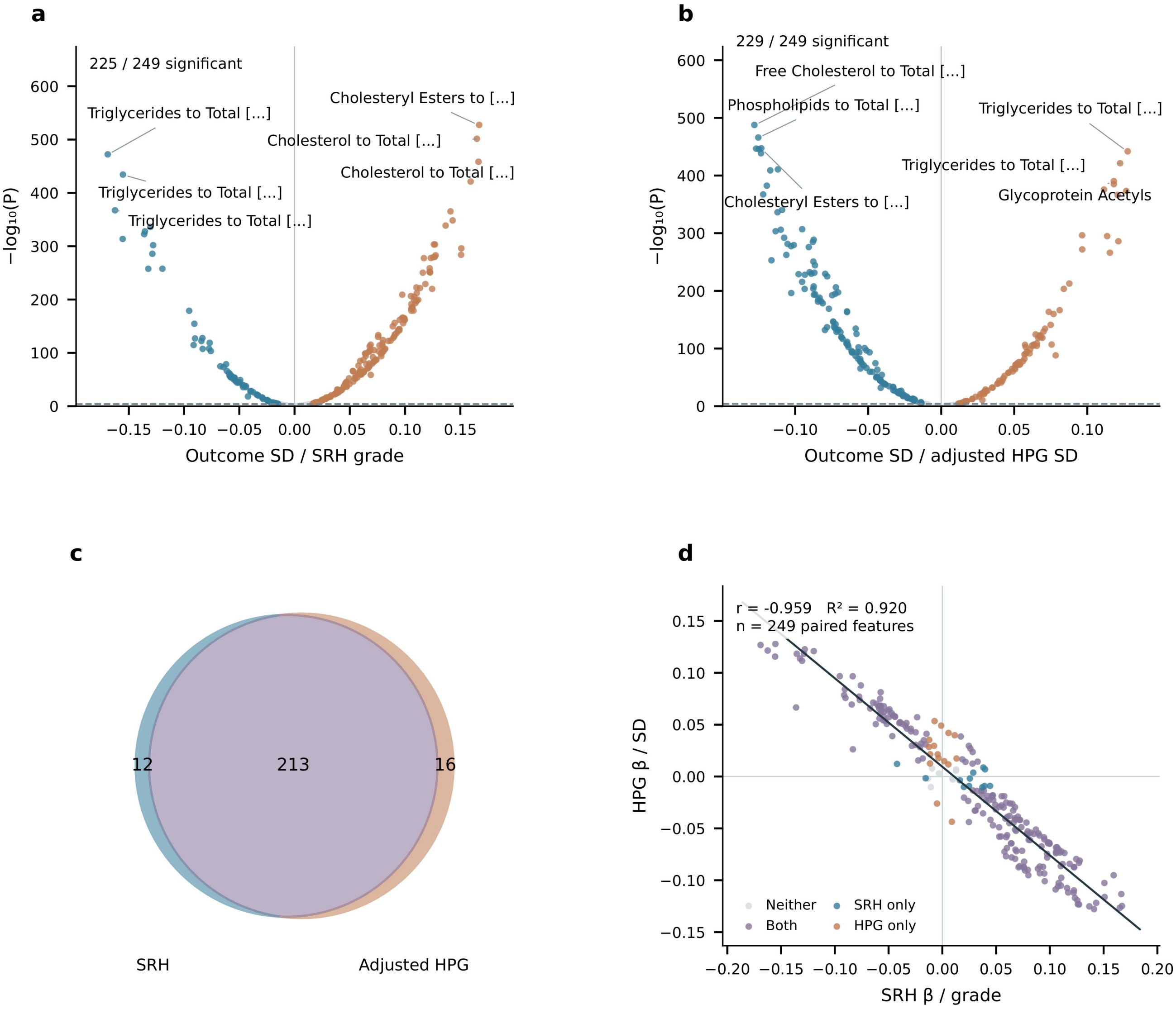


**Supplementary Fig. S10. Metabolite associations with SRH and HPG.**
**a,b**, Volcano plots show standardized metabolite effects per SRH category or HPG SD against $-\log_{10}(P)$. Dashed lines denote Bonferroni correction across 249 metabolites and both measures. **c**, Overlap of significant associations. **d**, Paired effects for all 249 metabolites; the line is a least-squares fit, with Pearson $r$ and $R^2$. In d, colours distinguish SRH-only, HPG-only, shared and non-significant associations.

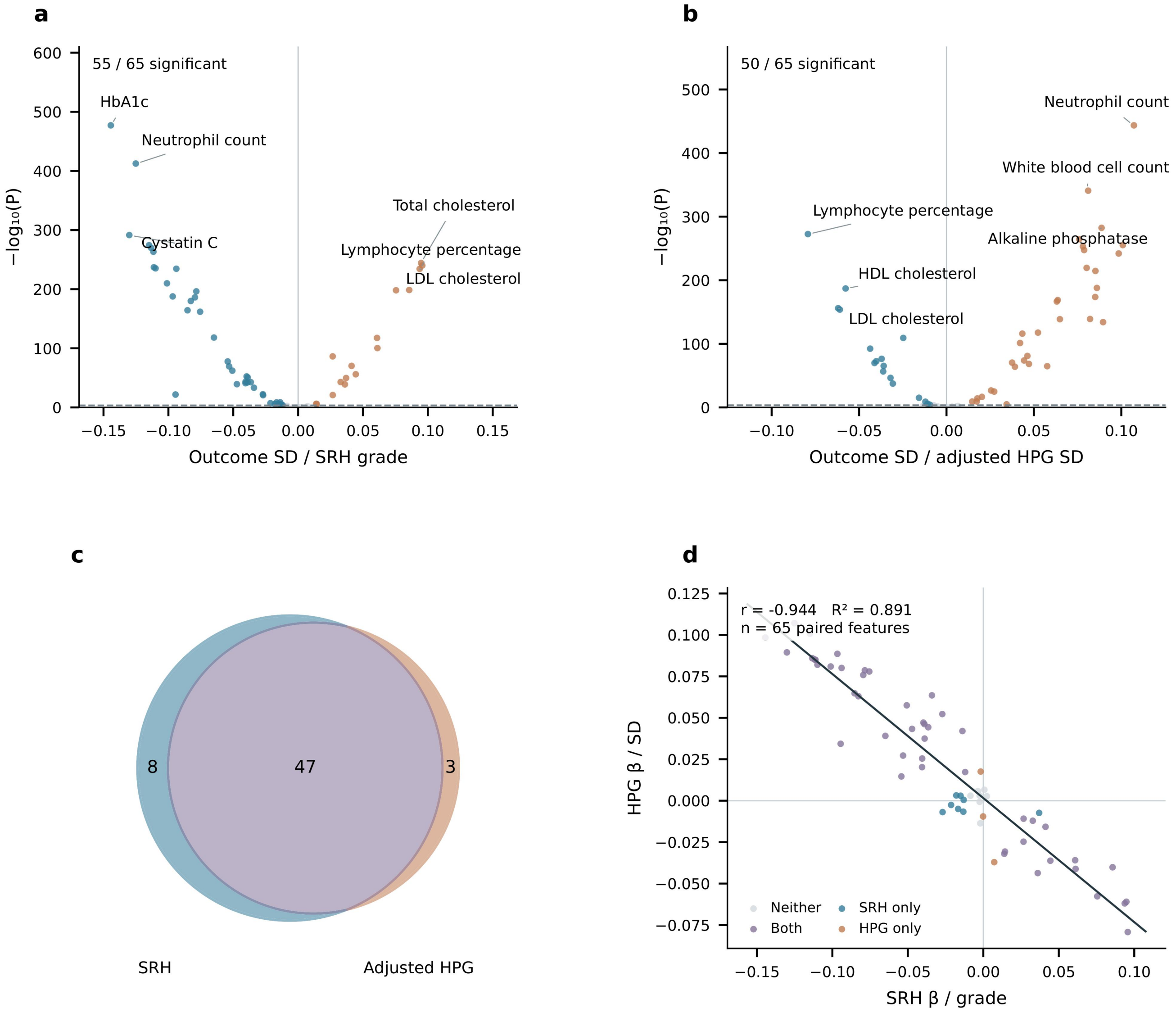


**Supplementary Fig. S11. Blood biomarker associations with SRH and HPG.**
**a,b**, Volcano plots show standardized biomarker effects per SRH category or HPG SD against $-\log_{10}(P)$. Dashed lines denote Bonferroni correction across 65 biomarkers and both measures. **c**, Overlap of significant associations. **d**, Paired effects for all 65 biomarkers; the line is a least-squares fit, with Pearson $r$ and $R^2$. In d, colours distinguish SRH-only, HPG-only, shared and non-significant associations.

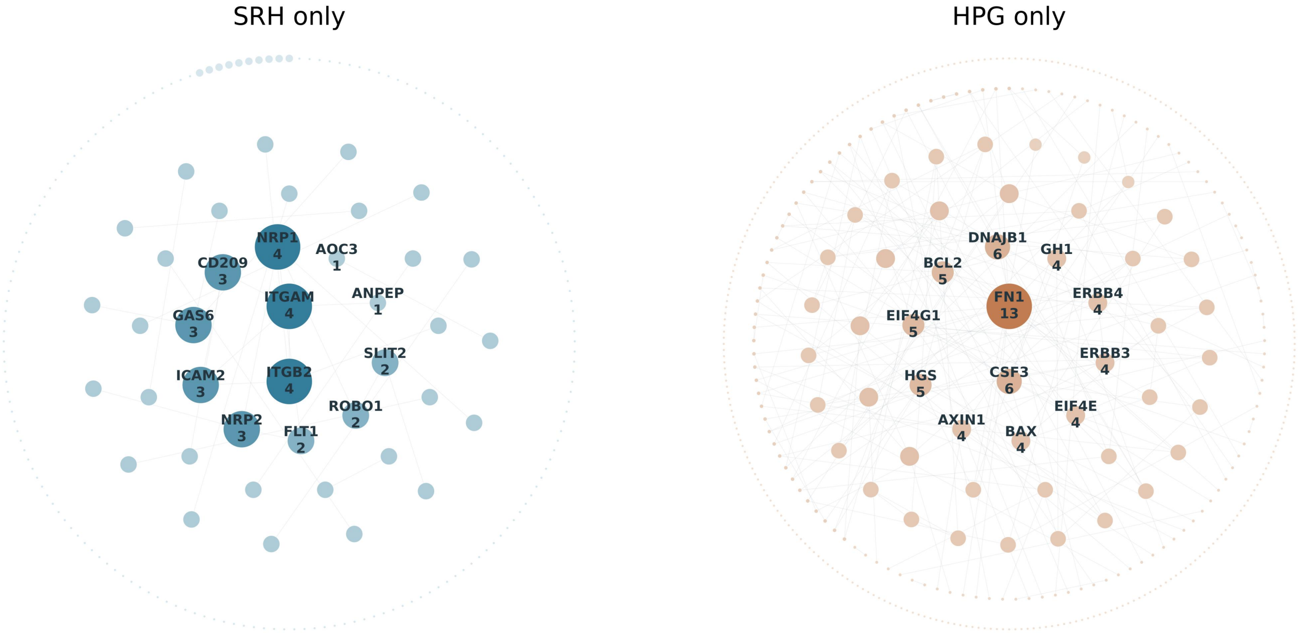


**Supplementary Fig. S12. Interaction networks of phenotype-specific proteins.**
Networks show proteins significant only for SRH or only for HPG under the joint protein-association Bonferroni threshold. Edges represent STRING v12 physical interaction scores ≥700. Node size, colour intensity and placement reflect degree within each complete phenotype-specific network; labels identify the 12 highest-degree nodes.

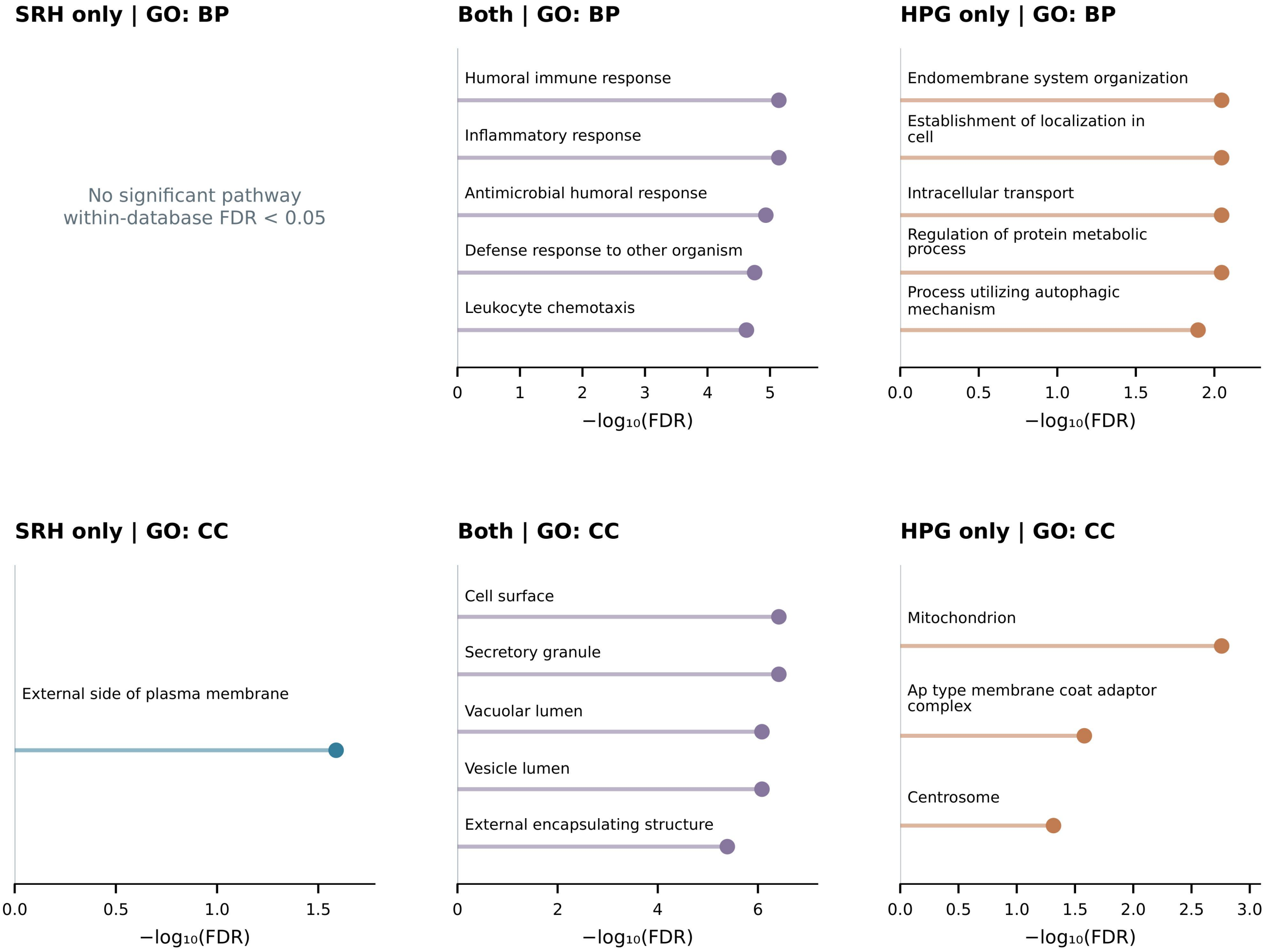


**Supplementary Fig. S13. Biological process and cellular component enrichment of disjoint protein sets.**
Rows show Gene Ontology biological process and cellular component; columns show SRH-only, shared and HPG-only significant proteins. Points show $-\log_{10}$(FDR) for up to five significant terms per panel. Blue, purple and orange distinguish the three sets. Tests use one-sided hypergeometric enrichment and within-set, within-database FDR < 0.05; empty panels indicate no significant term.

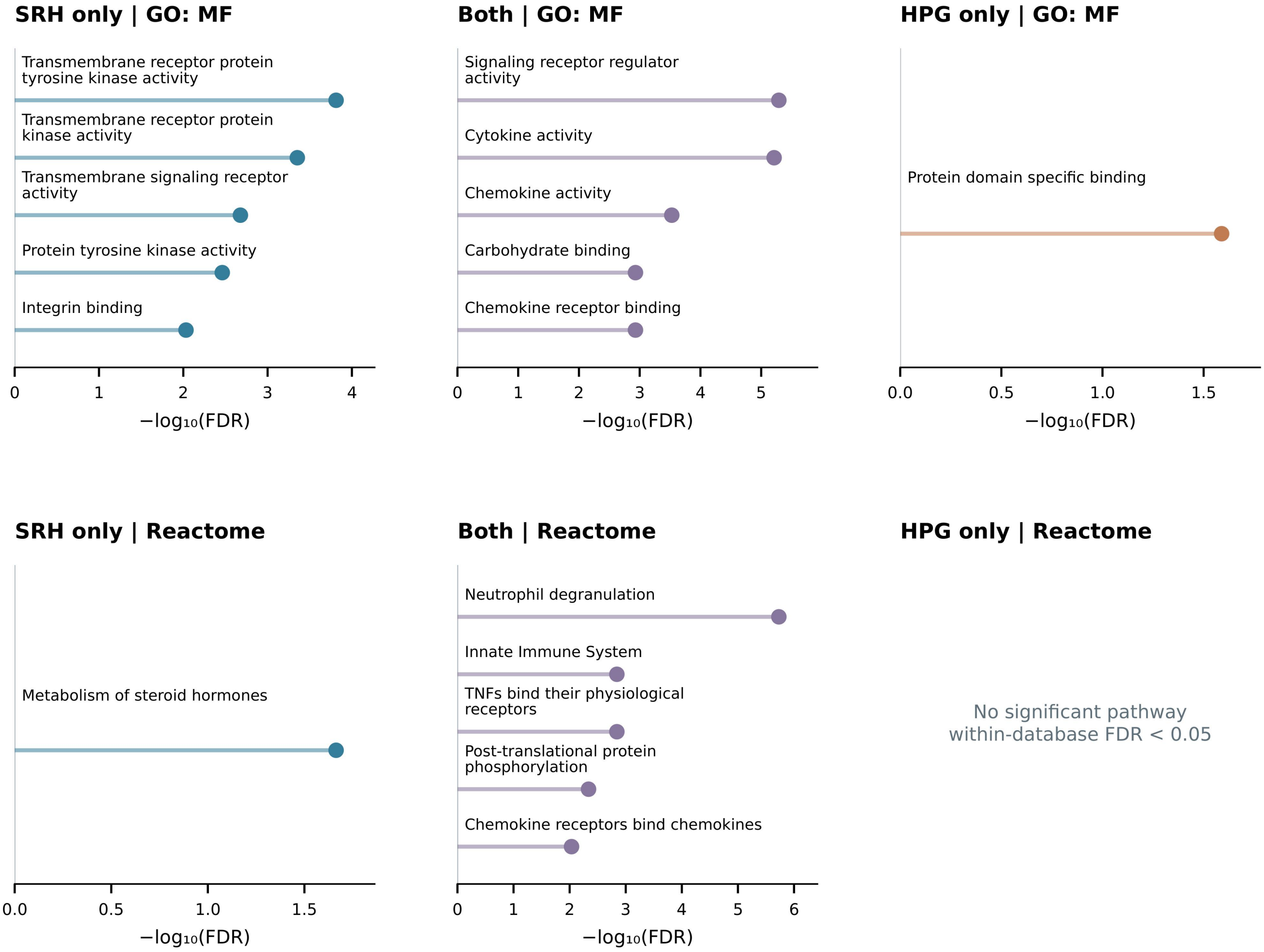


**Supplementary Fig. S14. Molecular function and Reactome enrichment of disjoint protein sets.**
Rows show Gene Ontology molecular function and Reactome; columns show SRH-only, shared and HPG-only significant proteins. Points show $-\log_{10}$(FDR) for up to five terms passing within-set, within-database FDR $< 0.05$. Blue, purple and orange distinguish the three sets; empty panels indicate no significant term.

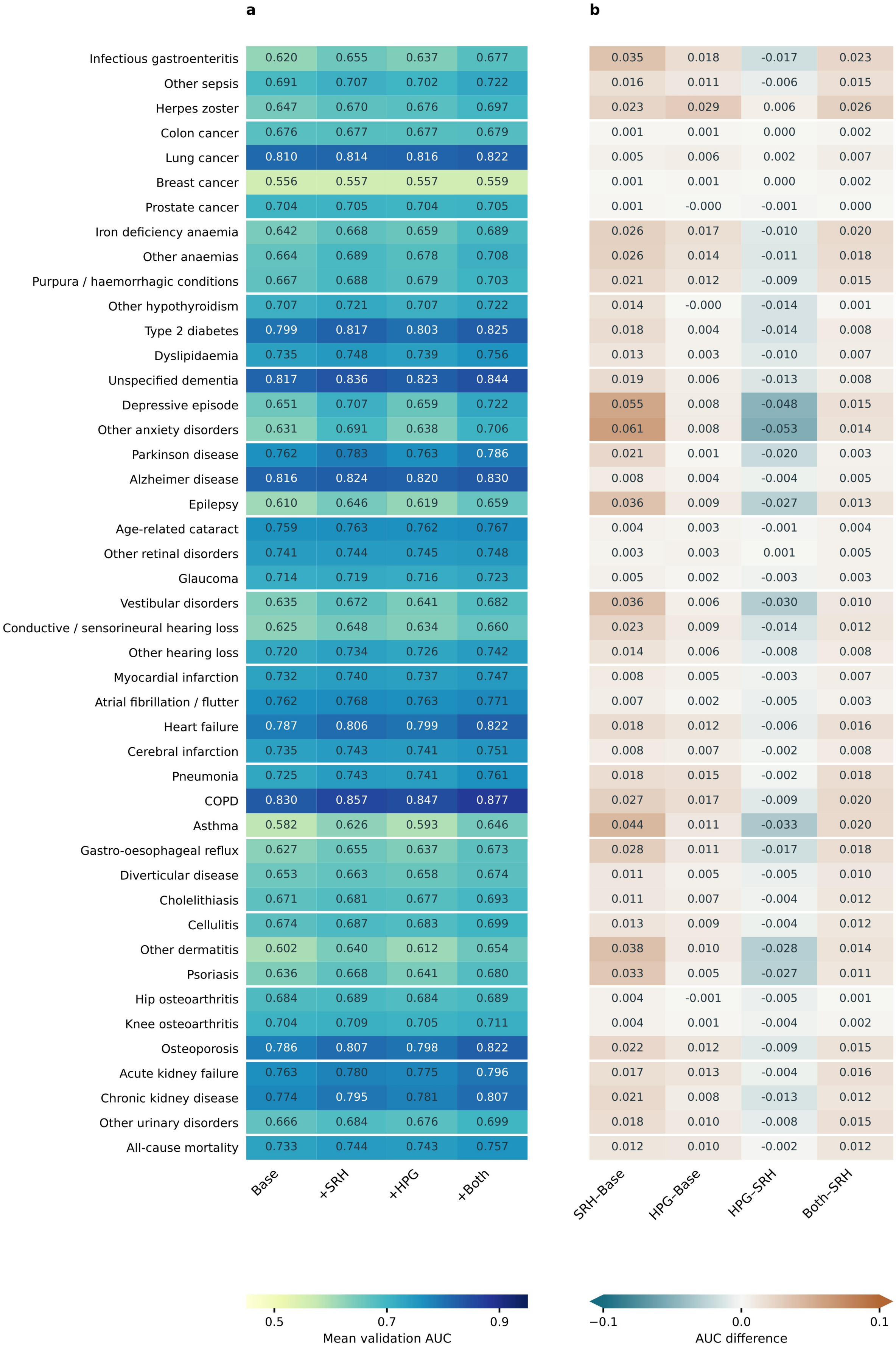



**Supplementary Fig. S15. Ten-year disease risk prediction.**
**a**, Mean held-out ten-year time-dependent AUC for baseline covariates alone (Base), with SRH, with HPG or with both, across 44 diseases and all-cause mortality. **b**, Mean paired outer-fold AUC differences for the labelled model comparisons. LASSO Cox models use ten outer validation folds and five inner folds, with matched samples across models. Numbers and colours encode AUC or raw AUC difference.

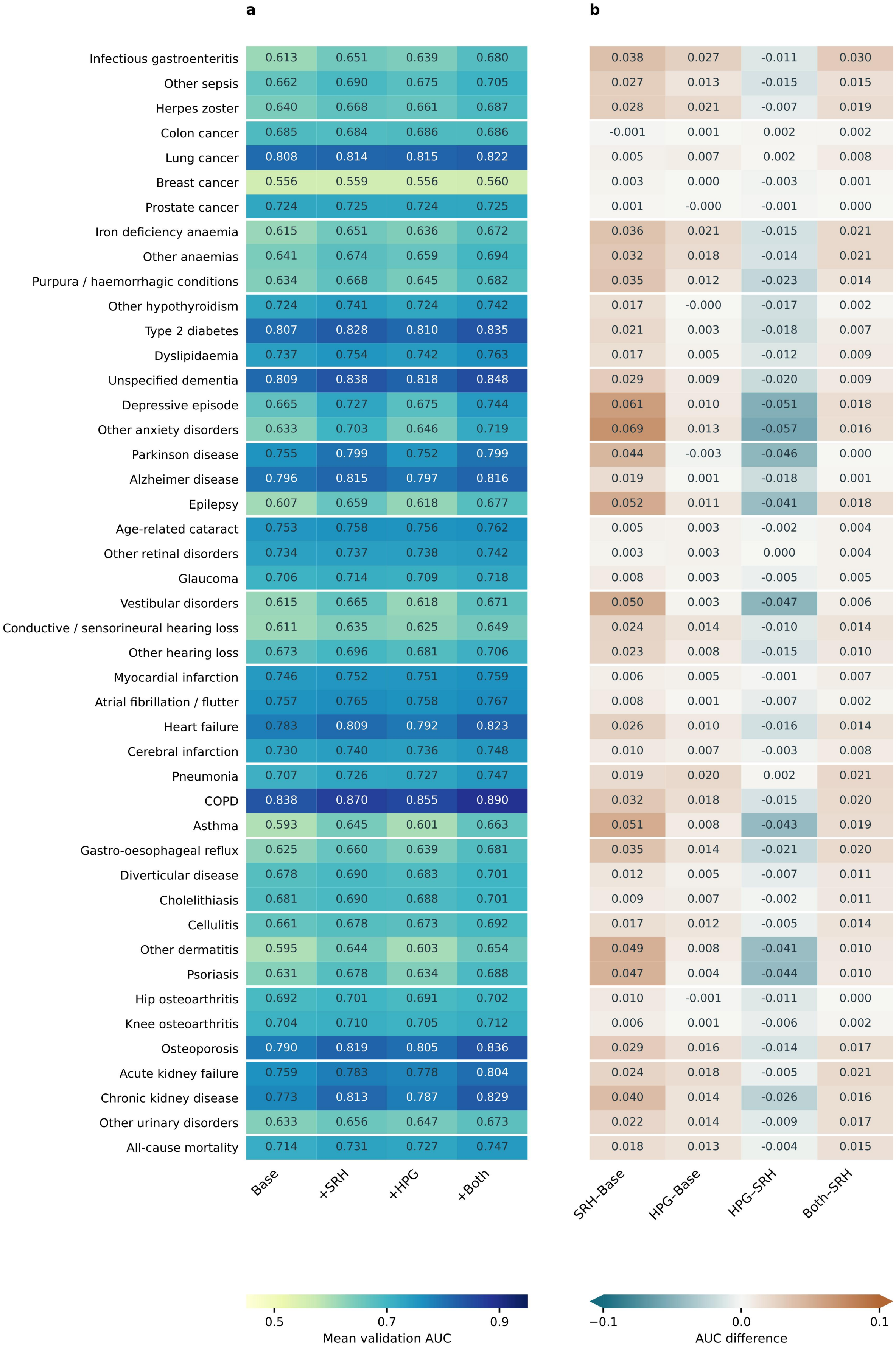


**Supplementary Fig. S16. Five-year disease risk prediction.**
**a**, Mean held-out five-year time-dependent AUC for baseline covariates alone (Base), with SRH, with HPG or with both, across 44 diseases and all-cause mortality. **b**, Mean paired outer-fold AUC differences for the labelled model comparisons. LASSO Cox models use ten outer validation folds and five inner folds, with matched samples across models. Numbers and colours encode AUC or raw AUC difference.

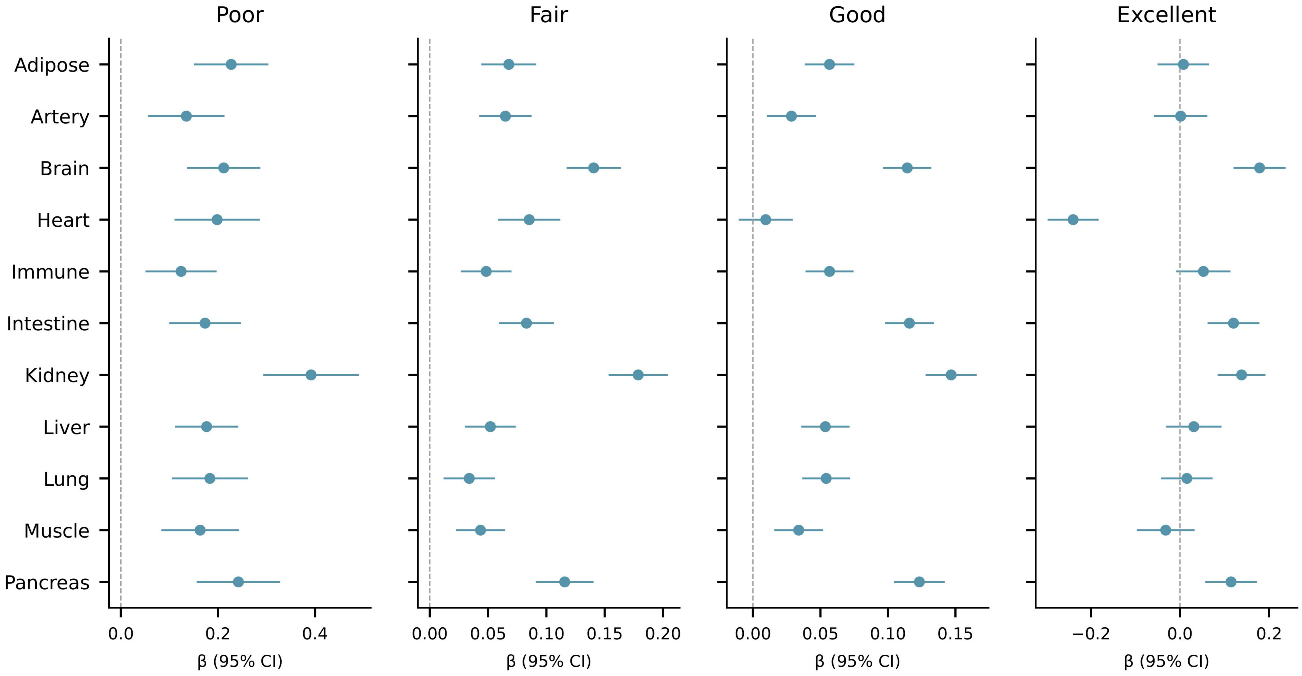


**Supplementary Fig. S17. HPG associations with organ age gaps within SRH categories.**
Panels show Poor, Fair, Good and Excellent SRH. Points and horizontal lines represent conditional HPG coefficients and 95% confidence intervals from SRH-category × HPG linear models with HC3 covariance. Effects are in organ-age-gap SD per full-cohort HPG SD; dashed lines mark zero. All 44 conditional estimates are shown.

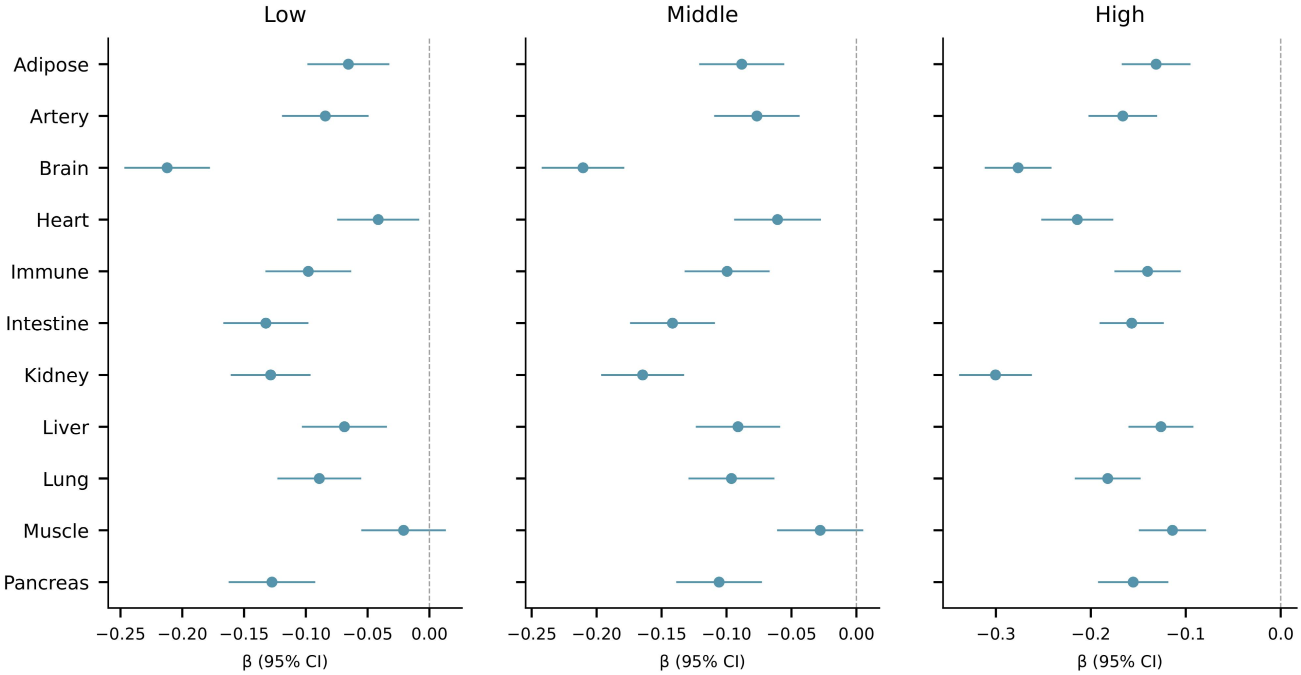


**Supplementary Fig. S18. SRH associations with organ age gaps within HPG tertiles.**
Panels show low, middle and high HPG tertiles. Points and horizontal lines represent SRH coefficients and 95% confidence intervals from separate covariate-adjusted linear models with HC3 covariance. Effects are in organ-age-gap SD per SRH category; dashed lines mark zero. Organ-gap scaling is fixed across the full organ-age sample. All 33 estimates are shown.

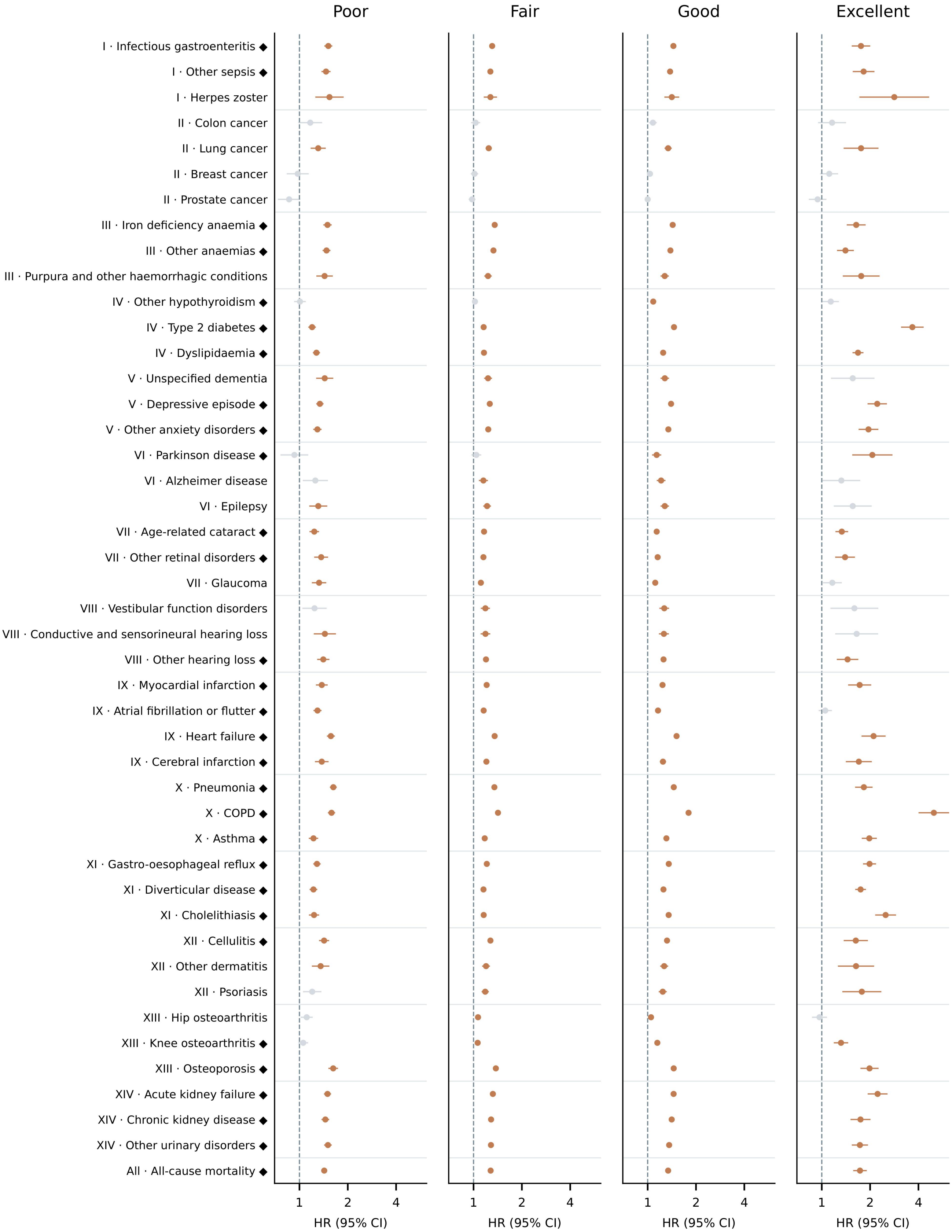


**Supplementary Fig. S19. HPG associations with incident disease within SRH categories.**
Panels show Poor, Fair, Good and Excellent SRH. Points and horizontal lines represent HPG hazard ratios and 95% confidence intervals from SRH-category × HPG Cox models, per full-cohort HPG SD. Axes are logarithmic; dashed lines mark HR = 1. Orange denotes Bonferroni-adjusted $P < 0.05$ across 180 conditional estimates; grey denotes other estimates. Diamonds beside outcome labels indicate overall interactions significant after correction across 45 outcomes.

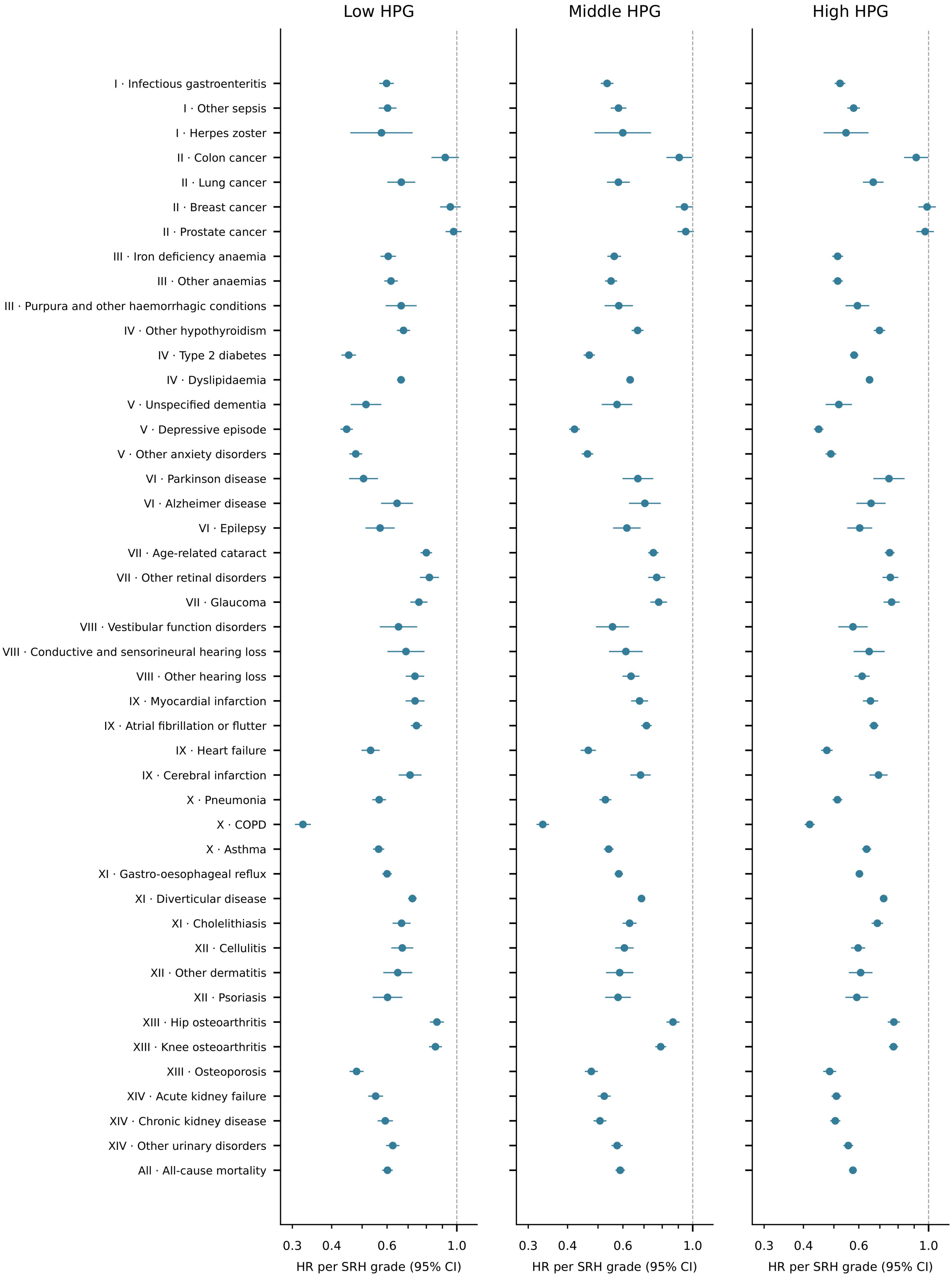


**Supplementary Fig. S20. SRH associations with incident disease within HPG tertiles.**
Panels show low, middle and high HPG tertiles. Points and horizontal lines represent hazard ratios and 95% confidence intervals per SRH-category increase from separate covariate-adjusted Cox models. The 44 diseases and all-cause mortality follow ICD chapter order. Horizontal axes are logarithmic and dashed lines mark HR = 1; all 135 estimates are shown.

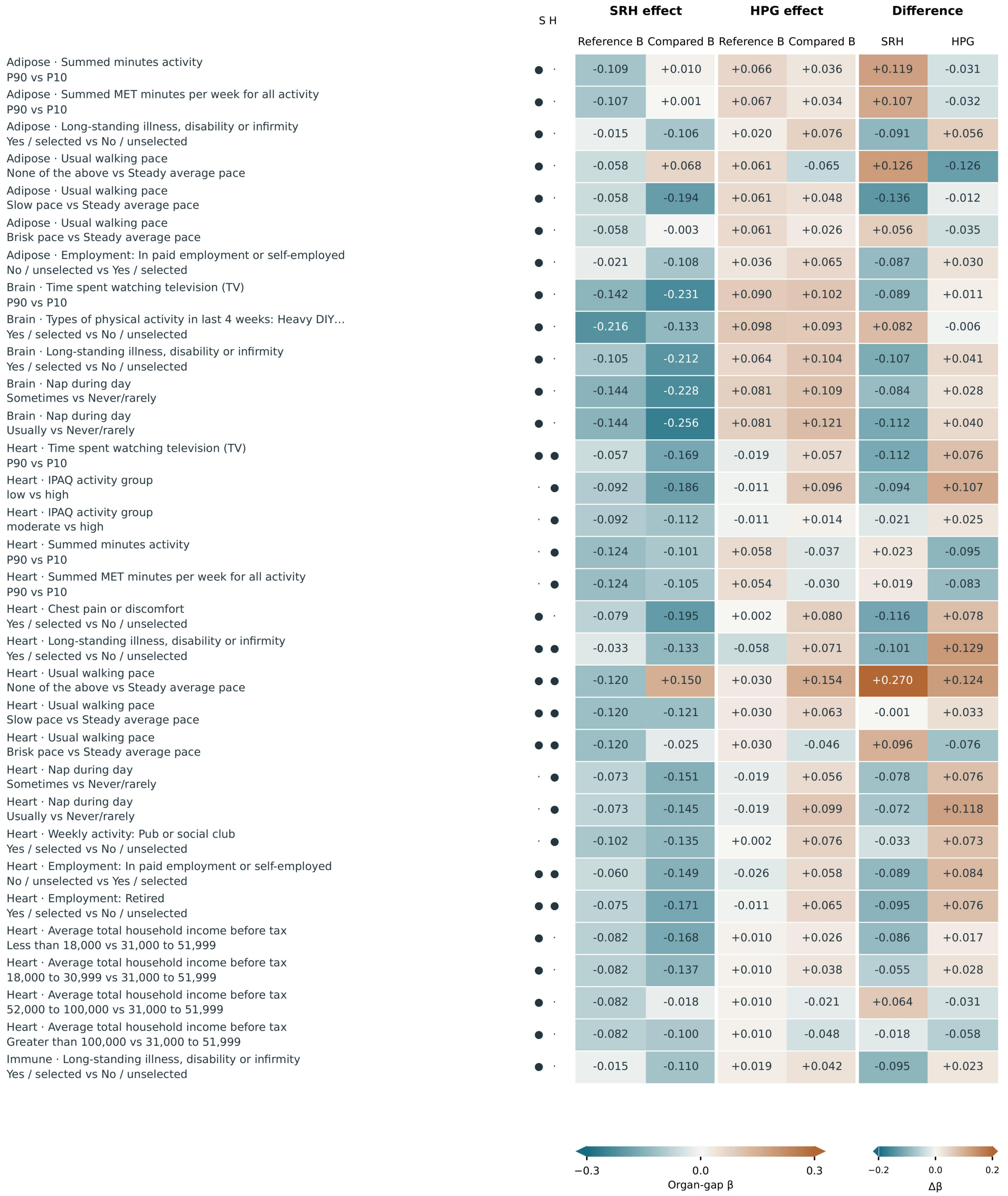

| | S | H | SRH effect | | HPG effect | | Difference | |
|---|---|---|---|---|---|---|---|---|
| | | | Reference B | Compared B | Reference B | Compared B | SRH | HPG |
| Adipose · Summed minutes activity<br>P90 vs P10 | ● | · | -0.109 | +0.010 | +0.066 | +0.036 | +0.119 | -0.031 |
| Adipose · Summed MET minutes per week for all activity<br>P90 vs P10 | ● | · | -0.107 | +0.001 | +0.067 | +0.034 | +0.107 | -0.032 |
| Adipose · Long-standing illness, disability or infirmity<br>Yes / selected vs No / unselected | ● | · | -0.015 | -0.106 | +0.020 | +0.076 | -0.091 | +0.056 |
| Adipose · Usual walking pace<br>None of the above vs Steady average pace | ● | · | -0.058 | +0.068 | +0.061 | -0.065 | +0.126 | -0.126 |
| Adipose · Usual walking pace<br>Slow pace vs Steady average pace | ● | · | -0.058 | -0.194 | +0.061 | +0.048 | -0.136 | -0.012 |
| Adipose · Usual walking pace<br>Brisk pace vs Steady average pace | ● | · | -0.058 | -0.003 | +0.061 | +0.026 | +0.056 | -0.035 |
| Adipose · Employment: In paid employment or self-employed<br>No / unselected vs Yes / selected | ● | · | -0.021 | -0.108 | +0.036 | +0.065 | -0.087 | +0.030 |
| Brain · Time spent watching television (TV)<br>P90 vs P10 | ● | · | -0.142 | -0.231 | +0.090 | +0.102 | -0.089 | +0.011 |
| Brain · Types of physical activity in last 4 weeks: Heavy DIY…<br>Yes / selected vs No / unselected | ● | · | -0.216 | -0.133 | +0.098 | +0.093 | +0.082 | -0.006 |
| Brain · Long-standing illness, disability or infirmity<br>Yes / selected vs No / unselected | ● | · | -0.105 | -0.212 | +0.064 | +0.104 | -0.107 | +0.041 |
| Brain · Nap during day<br>Sometimes vs Never/rarely | ● | · | -0.144 | -0.228 | +0.081 | +0.109 | -0.084 | +0.028 |
| Brain · Nap during day<br>Usually vs Never/rarely | ● | · | -0.144 | -0.256 | +0.081 | +0.121 | -0.112 | +0.040 |
| Heart · Time spent watching television (TV)<br>P90 vs P10 | ● | ● | -0.057 | -0.169 | -0.019 | +0.057 | -0.112 | +0.076 |
| Heart · IPAQ activity group<br>low vs high | · | ● | -0.092 | -0.186 | -0.011 | +0.096 | -0.094 | +0.107 |
| Heart · IPAQ activity group<br>moderate vs high | · | ● | -0.092 | -0.112 | -0.011 | +0.014 | -0.021 | +0.025 |
| Heart · Summed minutes activity<br>P90 vs P10 | · | ● | -0.124 | -0.101 | +0.058 | -0.037 | +0.023 | -0.095 |
| Heart · Summed MET minutes per week for all activity<br>P90 vs P10 | · | ● | -0.124 | -0.105 | +0.054 | -0.030 | +0.019 | -0.083 |
| Heart · Chest pain or discomfort<br>Yes / selected vs No / unselected | ● | · | -0.079 | -0.195 | +0.002 | +0.080 | -0.116 | +0.078 |
| Heart · Long-standing illness, disability or infirmity<br>Yes / selected vs No / unselected | ● | ● | -0.033 | -0.133 | -0.058 | +0.071 | -0.101 | +0.129 |
| Heart · Usual walking pace<br>None of the above vs Steady average pace | ● | ● | -0.120 | +0.150 | +0.030 | +0.154 | +0.270 | +0.124 |
| Heart · Usual walking pace<br>Slow pace vs Steady average pace | ● | ● | -0.120 | -0.121 | +0.030 | +0.063 | -0.001 | +0.033 |
| Heart · Usual walking pace<br>Brisk pace vs Steady average pace | ● | ● | -0.120 | -0.025 | +0.030 | -0.046 | +0.096 | -0.076 |
| Heart · Nap during day<br>Sometimes vs Never/rarely | · | ● | -0.073 | -0.151 | -0.019 | +0.056 | -0.078 | +0.076 |
| Heart · Nap during day<br>Usually vs Never/rarely | · | ● | -0.073 | -0.145 | -0.019 | +0.099 | -0.072 | +0.118 |
| Heart · Weekly activity: Pub or social club<br>Yes / selected vs No / unselected | · | ● | -0.102 | -0.135 | +0.002 | +0.076 | -0.033 | +0.073 |
| Heart · Employment: In paid employment or self-employed<br>No / unselected vs Yes / selected | ● | ● | -0.060 | -0.149 | -0.026 | +0.058 | -0.089 | +0.084 |
| Heart · Employment: Retired<br>Yes / selected vs No / unselected | ● | ● | -0.075 | -0.171 | -0.011 | +0.065 | -0.095 | +0.076 |
| Heart · Average total household income before tax<br>Less than 18,000 vs 31,000 to 51,999 | ● | · | -0.082 | -0.168 | +0.010 | +0.026 | -0.086 | +0.017 |
| Heart · Average total household income before tax<br>18,000 to 30,999 vs 31,000 to 51,999 | ● | · | -0.082 | -0.137 | +0.010 | +0.038 | -0.055 | +0.028 |
| Heart · Average total household income before tax<br>52,000 to 100,000 vs 31,000 to 51,999 | ● | · | -0.082 | -0.018 | +0.010 | -0.021 | +0.064 | -0.031 |
| Heart · Average total household income before tax<br>Greater than 100,000 vs 31,000 to 51,999 | ● | · | -0.082 | -0.100 | +0.010 | -0.048 | -0.018 | -0.058 |
| Immune · Long-standing illness, disability or infirmity<br>Yes / selected vs No / unselected | ● | · | -0.015 | -0.110 | +0.019 | +0.042 | -0.095 | +0.023 |



**Supplementary Fig. S21. Organ-age associations across behavioural context.**
Rows show all component contrasts of significant organ-age omnibus interactions. Columns show SRH and HPG coefficients at reference and compared behaviour levels, followed by compared-minus-reference differences. Continuous behaviours compare the 90th and 10th percentiles; categorical contrasts are labelled. Colours and numbers encode organ-gap $\beta$ per SRH category or HPG SD. Dots in S/H (SRH/HPG) mark parent interactions passing Bonferroni correction across 7,964 tests; × denotes an unavailable estimate. Colour scales saturate at the labelled limits.

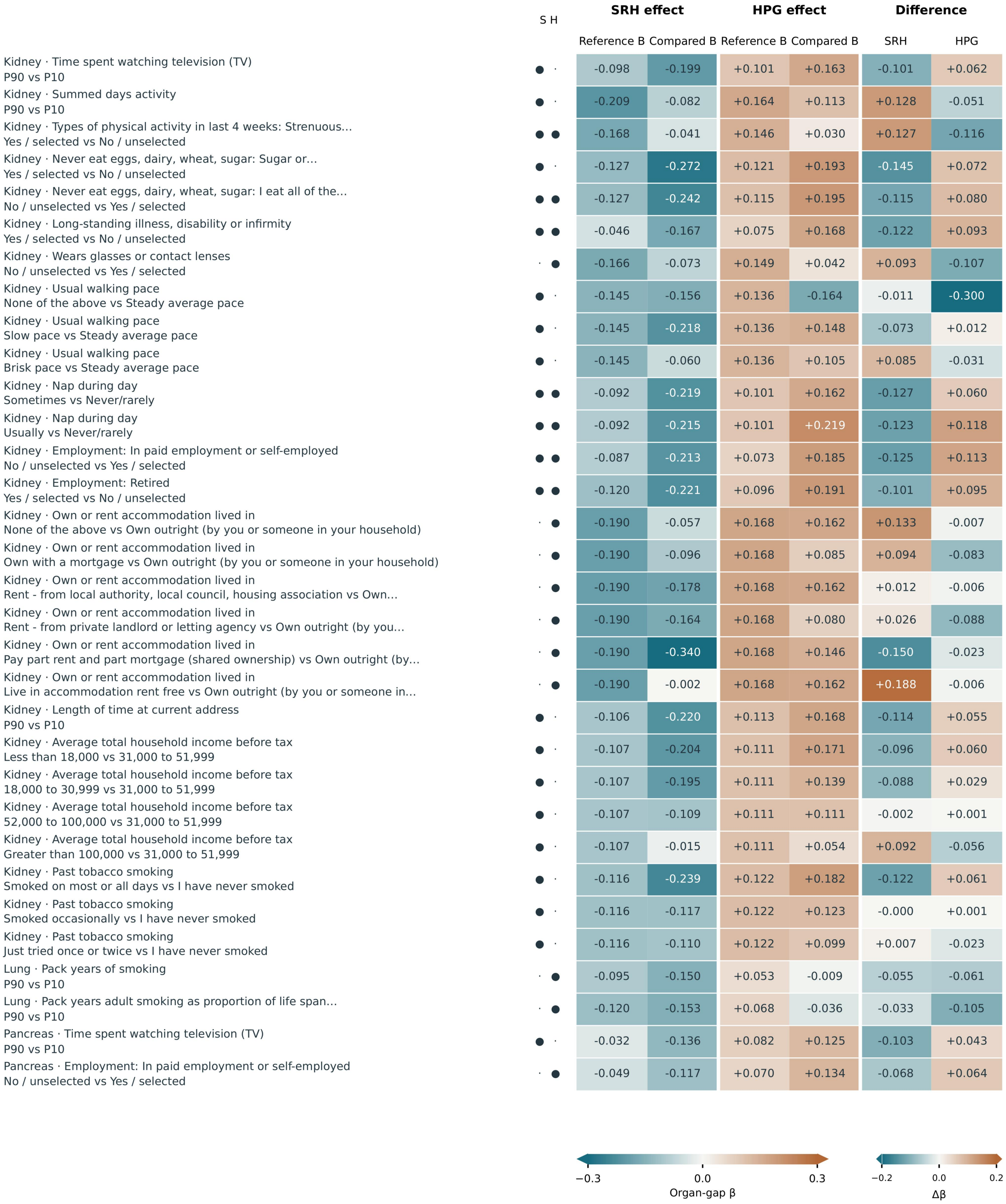

| | S | H | SRH effect | | HPG effect | | Difference | |
|---|---|---|---|---|---|---|---|---|
| | | | Reference B | Compared B | Reference B | Compared B | SRH | HPG |
| Kidney · Time spent watching television (TV)<br>P90 vs P10 | ● | · | -0.098 | -0.199 | +0.101 | +0.163 | -0.101 | +0.062 |
| Kidney · Summed days activity<br>P90 vs P10 | ● | · | -0.209 | -0.082 | +0.164 | +0.113 | +0.128 | -0.051 |
| Kidney · Types of physical activity in last 4 weeks: Strenuous…<br>Yes / selected vs No / unselected | ● | ● | -0.168 | -0.041 | +0.146 | +0.030 | +0.127 | -0.116 |
| Kidney · Never eat eggs, dairy, wheat, sugar: Sugar or…<br>Yes / selected vs No / unselected | ● | · | -0.127 | -0.272 | +0.121 | +0.193 | -0.145 | +0.072 |
| Kidney · Never eat eggs, dairy, wheat, sugar: I eat all of the…<br>No / unselected vs Yes / selected | ● | ● | -0.127 | -0.242 | +0.115 | +0.195 | -0.115 | +0.080 |
| Kidney · Long-standing illness, disability or infirmity<br>Yes / selected vs No / unselected | ● | ● | -0.046 | -0.167 | +0.075 | +0.168 | -0.122 | +0.093 |
| Kidney · Wears glasses or contact lenses<br>No / unselected vs Yes / selected | · | ● | -0.166 | -0.073 | +0.149 | +0.042 | +0.093 | -0.107 |
| Kidney · Usual walking pace<br>None of the above vs Steady average pace | ● | · | -0.145 | -0.156 | +0.136 | -0.164 | -0.011 | -0.300 |
| Kidney · Usual walking pace<br>Slow pace vs Steady average pace | ● | · | -0.145 | -0.218 | +0.136 | +0.148 | -0.073 | +0.012 |
| Kidney · Usual walking pace<br>Brisk pace vs Steady average pace | ● | · | -0.145 | -0.060 | +0.136 | +0.105 | +0.085 | -0.031 |
| Kidney · Nap during day<br>Sometimes vs Never/rarely | ● | ● | -0.092 | -0.219 | +0.101 | +0.162 | -0.127 | +0.060 |
| Kidney · Nap during day<br>Usually vs Never/rarely | ● | ● | -0.092 | -0.215 | +0.101 | +0.219 | -0.123 | +0.118 |
| Kidney · Employment: In paid employment or self-employed<br>No / unselected vs Yes / selected | ● | ● | -0.087 | -0.213 | +0.073 | +0.185 | -0.125 | +0.113 |
| Kidney · Employment: Retired<br>Yes / selected vs No / unselected | ● | ● | -0.120 | -0.221 | +0.096 | +0.191 | -0.101 | +0.095 |
| Kidney · Own or rent accommodation lived in<br>None of the above vs Own outright (by you or someone in your household) | · | ● | -0.190 | -0.057 | +0.168 | +0.162 | +0.133 | -0.007 |
| Kidney · Own or rent accommodation lived in<br>Own with a mortgage vs Own outright (by you or someone in your household) | · | ● | -0.190 | -0.096 | +0.168 | +0.085 | +0.094 | -0.083 |
| Kidney · Own or rent accommodation lived in<br>Rent - from local authority, local council, housing association vs Own… | · | ● | -0.190 | -0.178 | +0.168 | +0.162 | +0.012 | -0.006 |
| Kidney · Own or rent accommodation lived in<br>Rent - from private landlord or letting agency vs Own outright (by you… | · | ● | -0.190 | -0.164 | +0.168 | +0.080 | +0.026 | -0.088 |
| Kidney · Own or rent accommodation lived in<br>Pay part rent and part mortgage (shared ownership) vs Own outright (by… | · | ● | -0.190 | -0.340 | +0.168 | +0.146 | -0.150 | -0.023 |
| Kidney · Own or rent accommodation lived in<br>Live in accommodation rent free vs Own outright (by you or someone in… | · | ● | -0.190 | -0.002 | +0.168 | +0.162 | +0.188 | -0.006 |
| Kidney · Length of time at current address<br>P90 vs P10 | ● | · | -0.106 | -0.220 | +0.113 | +0.168 | -0.114 | +0.055 |
| Kidney · Average total household income before tax<br>Less than 18,000 vs 31,000 to 51,999 | ● | · | -0.107 | -0.204 | +0.111 | +0.171 | -0.096 | +0.060 |
| Kidney · Average total household income before tax<br>18,000 to 30,999 vs 31,000 to 51,999 | ● | · | -0.107 | -0.195 | +0.111 | +0.139 | -0.088 | +0.029 |
| Kidney · Average total household income before tax<br>52,000 to 100,000 vs 31,000 to 51,999 | ● | · | -0.107 | -0.109 | +0.111 | +0.111 | -0.002 | +0.001 |
| Kidney · Average total household income before tax<br>Greater than 100,000 vs 31,000 to 51,999 | ● | · | -0.107 | -0.015 | +0.111 | +0.054 | +0.092 | -0.056 |
| Kidney · Past tobacco smoking<br>Smoked on most or all days vs I have never smoked | ● | · | -0.116 | -0.239 | +0.122 | +0.182 | -0.122 | +0.061 |
| Kidney · Past tobacco smoking<br>Smoked occasionally vs I have never smoked | ● | · | -0.116 | -0.117 | +0.122 | +0.123 | -0.000 | +0.001 |
| Kidney · Past tobacco smoking<br>Just tried once or twice vs I have never smoked | ● | · | -0.116 | -0.110 | +0.122 | +0.099 | +0.007 | -0.023 |
| Lung · Pack years of smoking<br>P90 vs P10 | · | ● | -0.095 | -0.150 | +0.053 | -0.009 | -0.055 | -0.061 |
| Lung · Pack years adult smoking as proportion of life span…<br>P90 vs P10 | · | ● | -0.120 | -0.153 | +0.068 | -0.036 | -0.033 | -0.105 |
| Pancreas · Time spent watching television (TV)<br>P90 vs P10 | ● | · | -0.032 | -0.136 | +0.082 | +0.125 | -0.103 | +0.043 |
| Pancreas · Employment: In paid employment or self-employed<br>No / unselected vs Yes / selected | · | ● | -0.049 | -0.117 | +0.070 | +0.134 | -0.068 | +0.064 |



**Supplementary Fig. S21. Organ-age associations across behavioural context (continued, page 2 of 2).**
Rows show additional behavioural contrasts using the same models and colour scales. Numbers give standardized organ-gap coefficients; dots in S/H identify Bonferroni-significant parent interactions and × denotes an unavailable estimate.

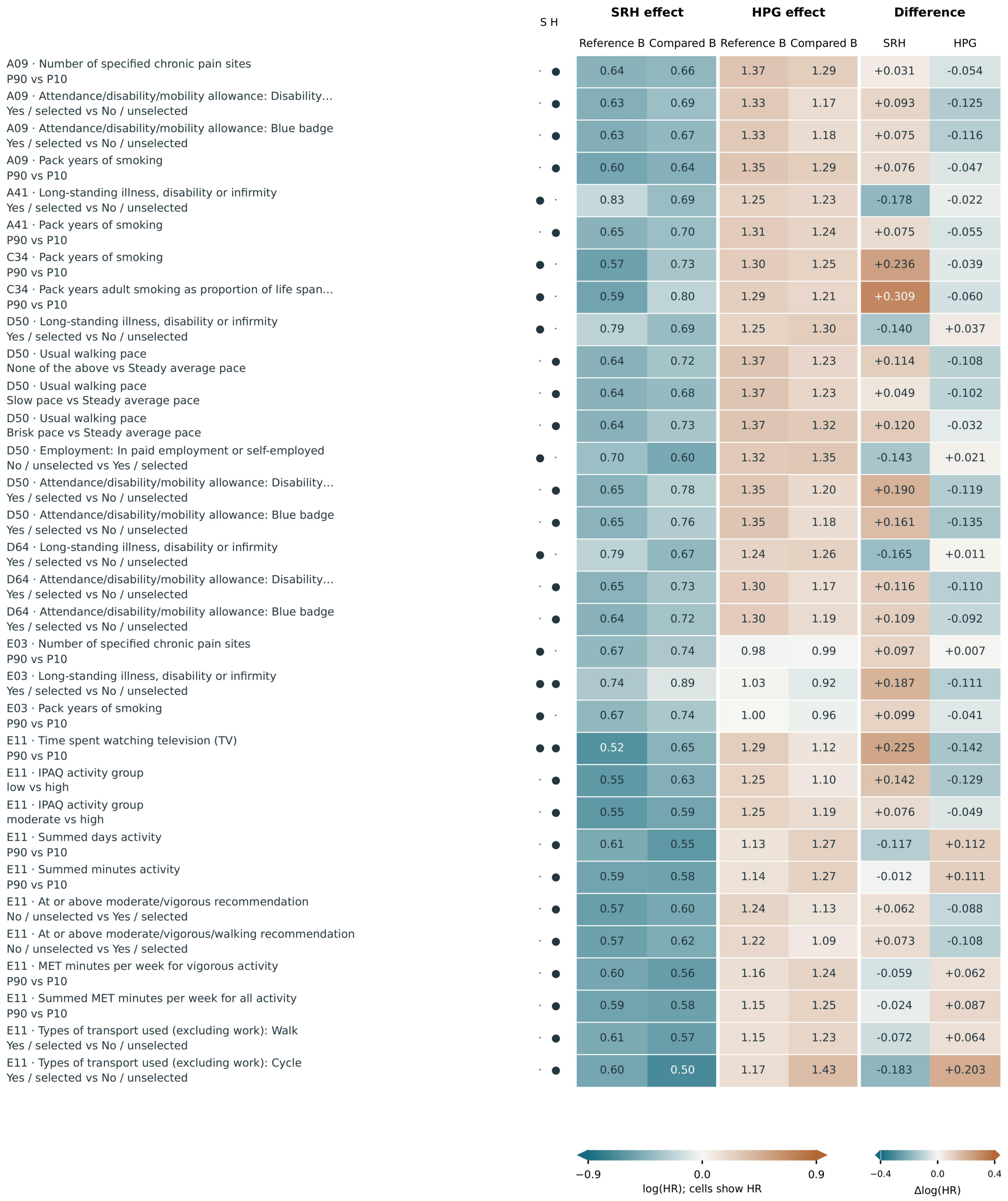

| | S | H | SRH effect | | HPG effect | | Difference | |
|---|---|---|---|---|---|---|---|---|
| | | | Reference B | Compared B | Reference B | Compared B | SRH | HPG |
| A09 · Number of specified chronic pain sites<br>P90 vs P10 | · | ● | 0.64 | 0.66 | 1.37 | 1.29 | +0.031 | -0.054 |
| A09 · Attendance/disability/mobility allowance: Disability…<br>Yes / selected vs No / unselected | · | ● | 0.63 | 0.69 | 1.33 | 1.17 | +0.093 | -0.125 |
| A09 · Attendance/disability/mobility allowance: Blue badge<br>Yes / selected vs No / unselected | · | ● | 0.63 | 0.67 | 1.33 | 1.18 | +0.075 | -0.116 |
| A09 · Pack years of smoking<br>P90 vs P10 | · | ● | 0.60 | 0.64 | 1.35 | 1.29 | +0.076 | -0.047 |
| A41 · Long-standing illness, disability or infirmity<br>Yes / selected vs No / unselected | ● | · | 0.83 | 0.69 | 1.25 | 1.23 | -0.178 | -0.022 |
| A41 · Pack years of smoking<br>P90 vs P10 | · | ● | 0.65 | 0.70 | 1.31 | 1.24 | +0.075 | -0.055 |
| C34 · Pack years of smoking<br>P90 vs P10 | ● | · | 0.57 | 0.73 | 1.30 | 1.25 | +0.236 | -0.039 |
| C34 · Pack years adult smoking as proportion of life span…<br>P90 vs P10 | ● | · | 0.59 | 0.80 | 1.29 | 1.21 | +0.309 | -0.060 |
| D50 · Long-standing illness, disability or infirmity<br>Yes / selected vs No / unselected | ● | · | 0.79 | 0.69 | 1.25 | 1.30 | -0.140 | +0.037 |
| D50 · Usual walking pace<br>None of the above vs Steady average pace | · | ● | 0.64 | 0.72 | 1.37 | 1.23 | +0.114 | -0.108 |
| D50 · Usual walking pace<br>Slow pace vs Steady average pace | · | ● | 0.64 | 0.68 | 1.37 | 1.23 | +0.049 | -0.102 |
| D50 · Usual walking pace<br>Brisk pace vs Steady average pace | · | ● | 0.64 | 0.73 | 1.37 | 1.32 | +0.120 | -0.032 |
| D50 · Employment: In paid employment or self-employed<br>No / unselected vs Yes / selected | ● | · | 0.70 | 0.60 | 1.32 | 1.35 | -0.143 | +0.021 |
| D50 · Attendance/disability/mobility allowance: Disability…<br>Yes / selected vs No / unselected | · | ● | 0.65 | 0.78 | 1.35 | 1.20 | +0.190 | -0.119 |
| D50 · Attendance/disability/mobility allowance: Blue badge<br>Yes / selected vs No / unselected | · | ● | 0.65 | 0.76 | 1.35 | 1.18 | +0.161 | -0.135 |
| D64 · Long-standing illness, disability or infirmity<br>Yes / selected vs No / unselected | ● | · | 0.79 | 0.67 | 1.24 | 1.26 | -0.165 | +0.011 |
| D64 · Attendance/disability/mobility allowance: Disability…<br>Yes / selected vs No / unselected | · | ● | 0.65 | 0.73 | 1.30 | 1.17 | +0.116 | -0.110 |
| D64 · Attendance/disability/mobility allowance: Blue badge<br>Yes / selected vs No / unselected | · | ● | 0.64 | 0.72 | 1.30 | 1.19 | +0.109 | -0.092 |
| E03 · Number of specified chronic pain sites<br>P90 vs P10 | ● | · | 0.67 | 0.74 | 0.98 | 0.99 | +0.097 | +0.007 |
| E03 · Long-standing illness, disability or infirmity<br>Yes / selected vs No / unselected | ● | ● | 0.74 | 0.89 | 1.03 | 0.92 | +0.187 | -0.111 |
| E03 · Pack years of smoking<br>P90 vs P10 | ● | · | 0.67 | 0.74 | 1.00 | 0.96 | +0.099 | -0.041 |
| E11 · Time spent watching television (TV)<br>P90 vs P10 | ● | ● | 0.52 | 0.65 | 1.29 | 1.12 | +0.225 | -0.142 |
| E11 · IPAQ activity group<br>low vs high | · | ● | 0.55 | 0.63 | 1.25 | 1.10 | +0.142 | -0.129 |
| E11 · IPAQ activity group<br>moderate vs high | · | ● | 0.55 | 0.59 | 1.25 | 1.19 | +0.076 | -0.049 |
| E11 · Summed days activity<br>P90 vs P10 | · | ● | 0.61 | 0.55 | 1.13 | 1.27 | -0.117 | +0.112 |
| E11 · Summed minutes activity<br>P90 vs P10 | · | ● | 0.59 | 0.58 | 1.14 | 1.27 | -0.012 | +0.111 |
| E11 · At or above moderate/vigorous recommendation<br>No / unselected vs Yes / selected | · | ● | 0.57 | 0.60 | 1.24 | 1.13 | +0.062 | -0.088 |
| E11 · At or above moderate/vigorous/walking recommendation<br>No / unselected vs Yes / selected | · | ● | 0.57 | 0.62 | 1.22 | 1.09 | +0.073 | -0.108 |
| E11 · MET minutes per week for vigorous activity<br>P90 vs P10 | · | ● | 0.60 | 0.56 | 1.16 | 1.24 | -0.059 | +0.062 |
| E11 · Summed MET minutes per week for all activity<br>P90 vs P10 | · | ● | 0.59 | 0.58 | 1.15 | 1.25 | -0.024 | +0.087 |
| E11 · Types of transport used (excluding work): Walk<br>Yes / selected vs No / unselected | · | ● | 0.61 | 0.57 | 1.15 | 1.23 | -0.072 | +0.064 |
| E11 · Types of transport used (excluding work): Cycle<br>Yes / selected vs No / unselected | · | ● | 0.60 | 0.50 | 1.17 | 1.43 | -0.183 | +0.203 |



**Supplementary Fig. S22. Disease associations across behavioural context.**
Rows show all component contrasts of significant disease omnibus interactions. The first four columns show SRH and HPG hazard ratios at reference and compared behaviour levels; the last two show compared-minus-reference differences in log(HR). Continuous behaviours compare the 90th and 10th percentiles; categorical contrasts are labelled. Dots in S/H (SRH/HPG) mark parent interactions passing Bonferroni correction across 32,580 tests; × denotes an unavailable estimate. Colours encode log(HR) or its difference and saturate at the labelled limits.

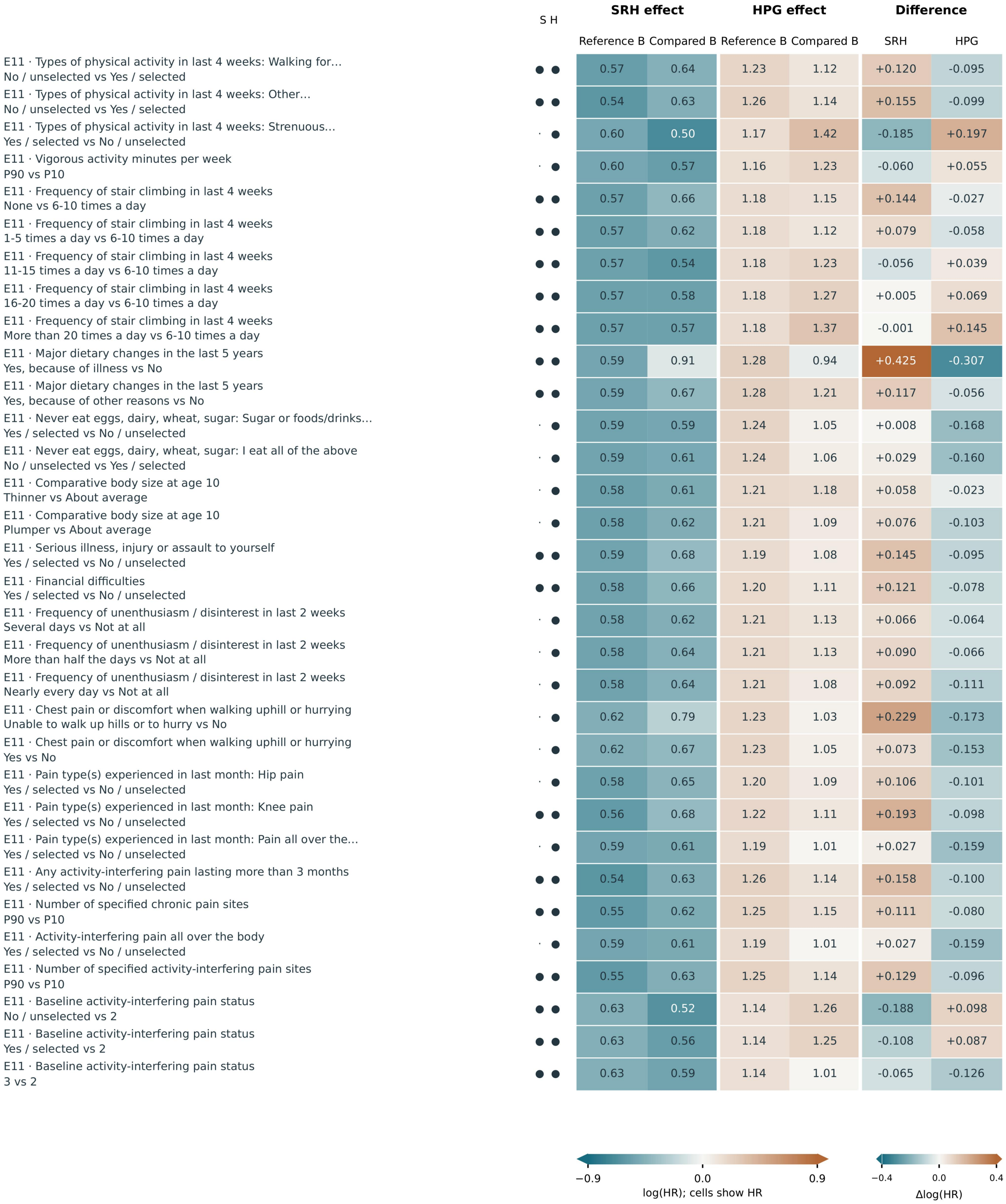

| | S | H | SRH effect | | HPG effect | | Difference | |
| --- | --- | --- | --- | --- | --- | --- | --- | --- |
| | | | Reference B | Compared B | Reference B | Compared B | SRH | HPG |
| E11 · Types of physical activity in last 4 weeks: Walking for…<br>No / unselected vs Yes / selected | ● | ● | 0.57 | 0.64 | 1.23 | 1.12 | +0.120 | -0.095 |
| E11 · Types of physical activity in last 4 weeks: Other…<br>No / unselected vs Yes / selected | ● | ● | 0.54 | 0.63 | 1.26 | 1.14 | +0.155 | -0.099 |
| E11 · Types of physical activity in last 4 weeks: Strenuous…<br>Yes / selected vs No / unselected | · | ● | 0.60 | 0.50 | 1.17 | 1.42 | -0.185 | +0.197 |
| E11 · Vigorous activity minutes per week<br>P90 vs P10 | · | ● | 0.60 | 0.57 | 1.16 | 1.23 | -0.060 | +0.055 |
| E11 · Frequency of stair climbing in last 4 weeks<br>None vs 6-10 times a day | ● | ● | 0.57 | 0.66 | 1.18 | 1.15 | +0.144 | -0.027 |
| E11 · Frequency of stair climbing in last 4 weeks<br>1-5 times a day vs 6-10 times a day | ● | ● | 0.57 | 0.62 | 1.18 | 1.12 | +0.079 | -0.058 |
| E11 · Frequency of stair climbing in last 4 weeks<br>11-15 times a day vs 6-10 times a day | ● | ● | 0.57 | 0.54 | 1.18 | 1.23 | -0.056 | +0.039 |
| E11 · Frequency of stair climbing in last 4 weeks<br>16-20 times a day vs 6-10 times a day | ● | ● | 0.57 | 0.58 | 1.18 | 1.27 | +0.005 | +0.069 |
| E11 · Frequency of stair climbing in last 4 weeks<br>More than 20 times a day vs 6-10 times a day | ● | ● | 0.57 | 0.57 | 1.18 | 1.37 | -0.001 | +0.145 |
| E11 · Major dietary changes in the last 5 years<br>Yes, because of illness vs No | ● | ● | 0.59 | 0.91 | 1.28 | 0.94 | +0.425 | -0.307 |
| E11 · Major dietary changes in the last 5 years<br>Yes, because of other reasons vs No | ● | ● | 0.59 | 0.67 | 1.28 | 1.21 | +0.117 | -0.056 |
| E11 · Never eat eggs, dairy, wheat, sugar: Sugar or foods/drinks…<br>Yes / selected vs No / unselected | · | ● | 0.59 | 0.59 | 1.24 | 1.05 | +0.008 | -0.168 |
| E11 · Never eat eggs, dairy, wheat, sugar: I eat all of the above<br>No / unselected vs Yes / selected | · | ● | 0.59 | 0.61 | 1.24 | 1.06 | +0.029 | -0.160 |
| E11 · Comparative body size at age 10<br>Thinner vs About average | · | ● | 0.58 | 0.61 | 1.21 | 1.18 | +0.058 | -0.023 |
| E11 · Comparative body size at age 10<br>Plumper vs About average | · | ● | 0.58 | 0.62 | 1.21 | 1.09 | +0.076 | -0.103 |
| E11 · Serious illness, injury or assault to yourself<br>Yes / selected vs No / unselected | ● | ● | 0.59 | 0.68 | 1.19 | 1.08 | +0.145 | -0.095 |
| E11 · Financial difficulties<br>Yes / selected vs No / unselected | ● | ● | 0.58 | 0.66 | 1.20 | 1.11 | +0.121 | -0.078 |
| E11 · Frequency of unenthusiasm / disinterest in last 2 weeks<br>Several days vs Not at all | · | ● | 0.58 | 0.62 | 1.21 | 1.13 | +0.066 | -0.064 |
| E11 · Frequency of unenthusiasm / disinterest in last 2 weeks<br>More than half the days vs Not at all | · | ● | 0.58 | 0.64 | 1.21 | 1.13 | +0.090 | -0.066 |
| E11 · Frequency of unenthusiasm / disinterest in last 2 weeks<br>Nearly every day vs Not at all | · | ● | 0.58 | 0.64 | 1.21 | 1.08 | +0.092 | -0.111 |
| E11 · Chest pain or discomfort when walking uphill or hurrying<br>Unable to walk up hills or to hurry vs No | · | ● | 0.62 | 0.79 | 1.23 | 1.03 | +0.229 | -0.173 |
| E11 · Chest pain or discomfort when walking uphill or hurrying<br>Yes vs No | · | ● | 0.62 | 0.67 | 1.23 | 1.05 | +0.073 | -0.153 |
| E11 · Pain type(s) experienced in last month: Hip pain<br>Yes / selected vs No / unselected | · | ● | 0.58 | 0.65 | 1.20 | 1.09 | +0.106 | -0.101 |
| E11 · Pain type(s) experienced in last month: Knee pain<br>Yes / selected vs No / unselected | ● | ● | 0.56 | 0.68 | 1.22 | 1.11 | +0.193 | -0.098 |
| E11 · Pain type(s) experienced in last month: Pain all over the…<br>Yes / selected vs No / unselected | · | ● | 0.59 | 0.61 | 1.19 | 1.01 | +0.027 | -0.159 |
| E11 · Any activity-interfering pain lasting more than 3 months<br>Yes / selected vs No / unselected | ● | ● | 0.54 | 0.63 | 1.26 | 1.14 | +0.158 | -0.100 |
| E11 · Number of specified chronic pain sites<br>P90 vs P10 | ● | ● | 0.55 | 0.62 | 1.25 | 1.15 | +0.111 | -0.080 |
| E11 · Activity-interfering pain all over the body<br>Yes / selected vs No / unselected | · | ● | 0.59 | 0.61 | 1.19 | 1.01 | +0.027 | -0.159 |
| E11 · Number of specified activity-interfering pain sites<br>P90 vs P10 | ● | ● | 0.55 | 0.63 | 1.25 | 1.14 | +0.129 | -0.096 |
| E11 · Baseline activity-interfering pain status<br>No / unselected vs 2 | ● | ● | 0.63 | 0.52 | 1.14 | 1.26 | -0.188 | +0.098 |
| E11 · Baseline activity-interfering pain status<br>Yes / selected vs 2 | ● | ● | 0.63 | 0.56 | 1.14 | 1.25 | -0.108 | +0.087 |
| E11 · Baseline activity-interfering pain status<br>3 vs 2 | ● | ● | 0.63 | 0.59 | 1.14 | 1.01 | -0.065 | -0.126 |



**Supplementary Fig. S22. Disease associations across behavioural context (continued, page 2 of 17).**
Rows show additional behavioural contrasts. The first four columns give hazard ratios at reference and compared levels; the last two give differences in log(HR). Dots in S/H identify Bonferroni-significant parent interactions; × denotes an unavailable estimate.

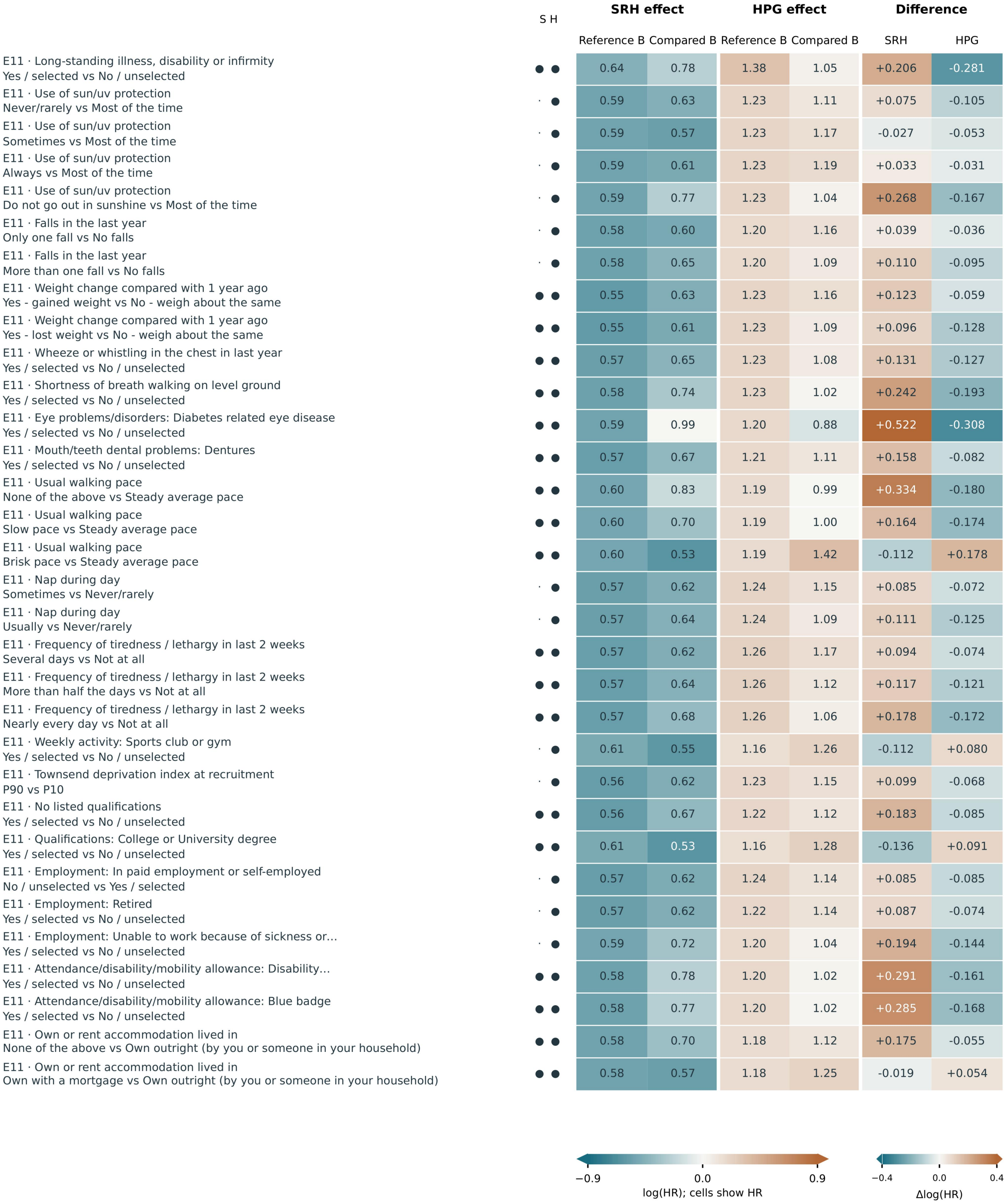

| | S | H | **SRH effect** | | **HPG effect** | | **Difference** | |
|---|---|---|---|---|---|---|---|---|
| | | | Reference B | Compared B | Reference B | Compared B | SRH | HPG |
| E11 · Long-standing illness, disability or infirmity<br>Yes / selected vs No / unselected | ● | ● | 0.64 | 0.78 | 1.38 | 1.05 | +0.206 | -0.281 |
| E11 · Use of sun/uv protection<br>Never/rarely vs Most of the time | · | ● | 0.59 | 0.63 | 1.23 | 1.11 | +0.075 | -0.105 |
| E11 · Use of sun/uv protection<br>Sometimes vs Most of the time | · | ● | 0.59 | 0.57 | 1.23 | 1.17 | -0.027 | -0.053 |
| E11 · Use of sun/uv protection<br>Always vs Most of the time | · | ● | 0.59 | 0.61 | 1.23 | 1.19 | +0.033 | -0.031 |
| E11 · Use of sun/uv protection<br>Do not go out in sunshine vs Most of the time | · | ● | 0.59 | 0.77 | 1.23 | 1.04 | +0.268 | -0.167 |
| E11 · Falls in the last year<br>Only one fall vs No falls | · | ● | 0.58 | 0.60 | 1.20 | 1.16 | +0.039 | -0.036 |
| E11 · Falls in the last year<br>More than one fall vs No falls | · | ● | 0.58 | 0.65 | 1.20 | 1.09 | +0.110 | -0.095 |
| E11 · Weight change compared with 1 year ago<br>Yes - gained weight vs No - weigh about the same | ● | ● | 0.55 | 0.63 | 1.23 | 1.16 | +0.123 | -0.059 |
| E11 · Weight change compared with 1 year ago<br>Yes - lost weight vs No - weigh about the same | ● | ● | 0.55 | 0.61 | 1.23 | 1.09 | +0.096 | -0.128 |
| E11 · Wheeze or whistling in the chest in last year<br>Yes / selected vs No / unselected | ● | ● | 0.57 | 0.65 | 1.23 | 1.08 | +0.131 | -0.127 |
| E11 · Shortness of breath walking on level ground<br>Yes / selected vs No / unselected | ● | ● | 0.58 | 0.74 | 1.23 | 1.02 | +0.242 | -0.193 |
| E11 · Eye problems/disorders: Diabetes related eye disease<br>Yes / selected vs No / unselected | ● | ● | 0.59 | 0.99 | 1.20 | 0.88 | +0.522 | -0.308 |
| E11 · Mouth/teeth dental problems: Dentures<br>Yes / selected vs No / unselected | ● | ● | 0.57 | 0.67 | 1.21 | 1.11 | +0.158 | -0.082 |
| E11 · Usual walking pace<br>None of the above vs Steady average pace | ● | ● | 0.60 | 0.83 | 1.19 | 0.99 | +0.334 | -0.180 |
| E11 · Usual walking pace<br>Slow pace vs Steady average pace | ● | ● | 0.60 | 0.70 | 1.19 | 1.00 | +0.164 | -0.174 |
| E11 · Usual walking pace<br>Brisk pace vs Steady average pace | ● | ● | 0.60 | 0.53 | 1.19 | 1.42 | -0.112 | +0.178 |
| E11 · Nap during day<br>Sometimes vs Never/rarely | · | ● | 0.57 | 0.62 | 1.24 | 1.15 | +0.085 | -0.072 |
| E11 · Nap during day<br>Usually vs Never/rarely | · | ● | 0.57 | 0.64 | 1.24 | 1.09 | +0.111 | -0.125 |
| E11 · Frequency of tiredness / lethargy in last 2 weeks<br>Several days vs Not at all | ● | ● | 0.57 | 0.62 | 1.26 | 1.17 | +0.094 | -0.074 |
| E11 · Frequency of tiredness / lethargy in last 2 weeks<br>More than half the days vs Not at all | ● | ● | 0.57 | 0.64 | 1.26 | 1.12 | +0.117 | -0.121 |
| E11 · Frequency of tiredness / lethargy in last 2 weeks<br>Nearly every day vs Not at all | ● | ● | 0.57 | 0.68 | 1.26 | 1.06 | +0.178 | -0.172 |
| E11 · Weekly activity: Sports club or gym<br>Yes / selected vs No / unselected | · | ● | 0.61 | 0.55 | 1.16 | 1.26 | -0.112 | +0.080 |
| E11 · Townsend deprivation index at recruitment<br>P90 vs P10 | · | ● | 0.56 | 0.62 | 1.23 | 1.15 | +0.099 | -0.068 |
| E11 · No listed qualifications<br>Yes / selected vs No / unselected | ● | ● | 0.56 | 0.67 | 1.22 | 1.12 | +0.183 | -0.085 |
| E11 · Qualifications: College or University degree<br>Yes / selected vs No / unselected | ● | ● | 0.61 | 0.53 | 1.16 | 1.28 | -0.136 | +0.091 |
| E11 · Employment: In paid employment or self-employed<br>No / unselected vs Yes / selected | · | ● | 0.57 | 0.62 | 1.24 | 1.14 | +0.085 | -0.085 |
| E11 · Employment: Retired<br>Yes / selected vs No / unselected | · | ● | 0.57 | 0.62 | 1.22 | 1.14 | +0.087 | -0.074 |
| E11 · Employment: Unable to work because of sickness or…<br>Yes / selected vs No / unselected | · | ● | 0.59 | 0.72 | 1.20 | 1.04 | +0.194 | -0.144 |
| E11 · Attendance/disability/mobility allowance: Disability…<br>Yes / selected vs No / unselected | ● | ● | 0.58 | 0.78 | 1.20 | 1.02 | +0.291 | -0.161 |
| E11 · Attendance/disability/mobility allowance: Blue badge<br>Yes / selected vs No / unselected | ● | ● | 0.58 | 0.77 | 1.20 | 1.02 | +0.285 | -0.168 |
| E11 · Own or rent accommodation lived in<br>None of the above vs Own outright (by you or someone in your household) | ● | ● | 0.58 | 0.70 | 1.18 | 1.12 | +0.175 | -0.055 |
| E11 · Own or rent accommodation lived in<br>Own with a mortgage vs Own outright (by you or someone in your household) | ● | ● | 0.58 | 0.57 | 1.18 | 1.25 | -0.019 | +0.054 |



**Supplementary Fig. S22. Disease associations across behavioural context (continued, page 3 of 17).**
Rows show additional behavioural contrasts. The first four columns give hazard ratios at reference and compared levels; the last two give differences in log(HR). Dots in S/H identify Bonferroni-significant parent interactions; × denotes an unavailable estimate.

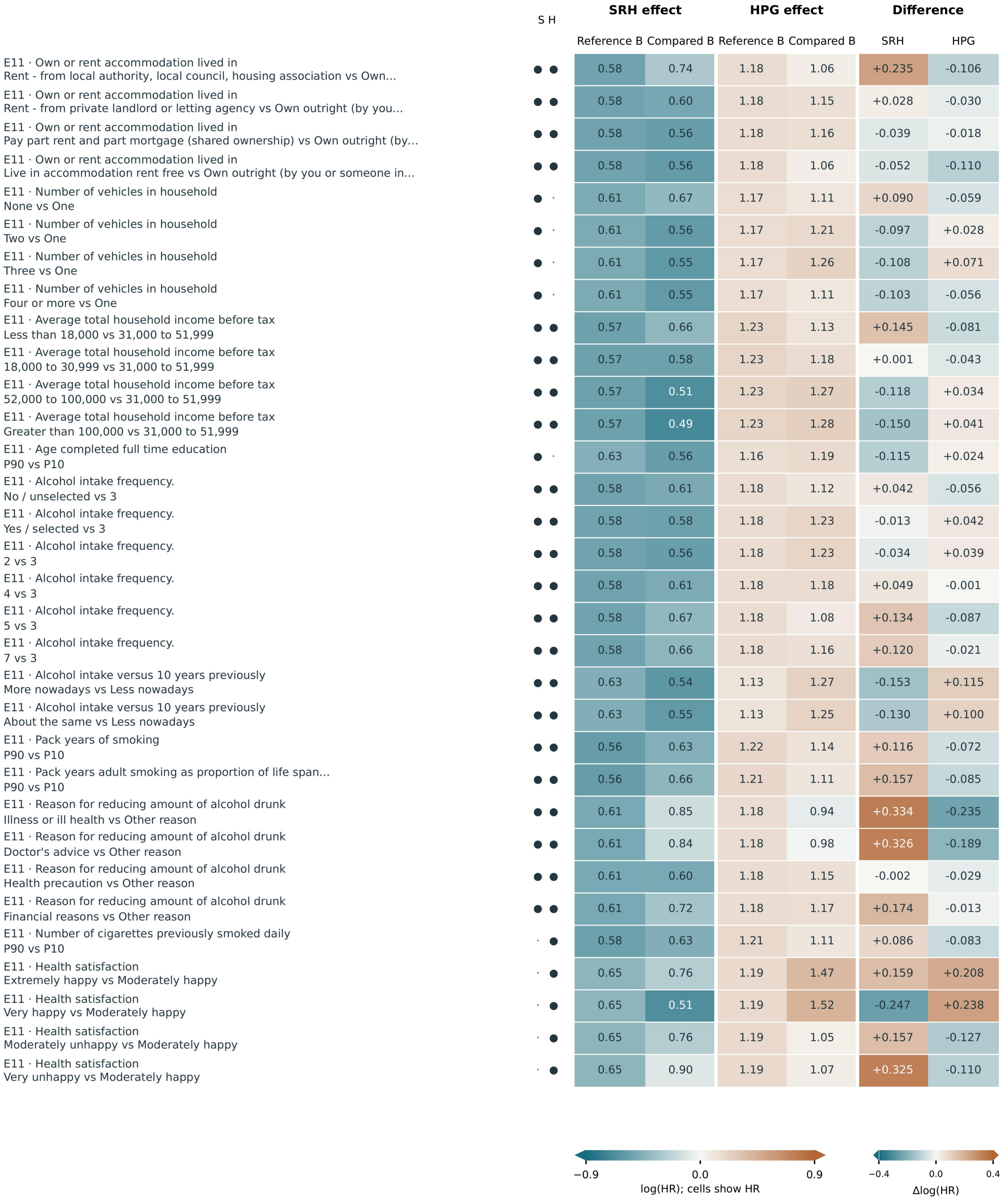

| | S | H | SRH effect | | HPG effect | | Difference | |
|---|---|---|---|---|---|---|---|---|
| | | | Reference B | Compared B | Reference B | Compared B | SRH | HPG |
| E11 · Own or rent accommodation lived in<br>Rent - from local authority, local council, housing association vs Own… | ● | ● | 0.58 | 0.74 | 1.18 | 1.06 | +0.235 | -0.106 |
| E11 · Own or rent accommodation lived in<br>Rent - from private landlord or letting agency vs Own outright (by you… | ● | ● | 0.58 | 0.60 | 1.18 | 1.15 | +0.028 | -0.030 |
| E11 · Own or rent accommodation lived in<br>Pay part rent and part mortgage (shared ownership) vs Own outright (by… | ● | ● | 0.58 | 0.56 | 1.18 | 1.16 | -0.039 | -0.018 |
| E11 · Own or rent accommodation lived in<br>Live in accommodation rent free vs Own outright (by you or someone in… | ● | ● | 0.58 | 0.56 | 1.18 | 1.06 | -0.052 | -0.110 |
| E11 · Number of vehicles in household<br>None vs One | ● | · | 0.61 | 0.67 | 1.17 | 1.11 | +0.090 | -0.059 |
| E11 · Number of vehicles in household<br>Two vs One | ● | · | 0.61 | 0.56 | 1.17 | 1.21 | -0.097 | +0.028 |
| E11 · Number of vehicles in household<br>Three vs One | ● | · | 0.61 | 0.55 | 1.17 | 1.26 | -0.108 | +0.071 |
| E11 · Number of vehicles in household<br>Four or more vs One | ● | · | 0.61 | 0.55 | 1.17 | 1.11 | -0.103 | -0.056 |
| E11 · Average total household income before tax<br>Less than 18,000 vs 31,000 to 51,999 | ● | ● | 0.57 | 0.66 | 1.23 | 1.13 | +0.145 | -0.081 |
| E11 · Average total household income before tax<br>18,000 to 30,999 vs 31,000 to 51,999 | ● | ● | 0.57 | 0.58 | 1.23 | 1.18 | +0.001 | -0.043 |
| E11 · Average total household income before tax<br>52,000 to 100,000 vs 31,000 to 51,999 | ● | ● | 0.57 | 0.51 | 1.23 | 1.27 | -0.118 | +0.034 |
| E11 · Average total household income before tax<br>Greater than 100,000 vs 31,000 to 51,999 | ● | ● | 0.57 | 0.49 | 1.23 | 1.28 | -0.150 | +0.041 |
| E11 · Age completed full time education<br>P90 vs P10 | ● | · | 0.63 | 0.56 | 1.16 | 1.19 | -0.115 | +0.024 |
| E11 · Alcohol intake frequency.<br>No / unselected vs 3 | ● | ● | 0.58 | 0.61 | 1.18 | 1.12 | +0.042 | -0.056 |
| E11 · Alcohol intake frequency.<br>Yes / selected vs 3 | ● | ● | 0.58 | 0.58 | 1.18 | 1.23 | -0.013 | +0.042 |
| E11 · Alcohol intake frequency.<br>2 vs 3 | ● | ● | 0.58 | 0.56 | 1.18 | 1.23 | -0.034 | +0.039 |
| E11 · Alcohol intake frequency.<br>4 vs 3 | ● | ● | 0.58 | 0.61 | 1.18 | 1.18 | +0.049 | -0.001 |
| E11 · Alcohol intake frequency.<br>5 vs 3 | ● | ● | 0.58 | 0.67 | 1.18 | 1.08 | +0.134 | -0.087 |
| E11 · Alcohol intake frequency.<br>7 vs 3 | ● | ● | 0.58 | 0.66 | 1.18 | 1.16 | +0.120 | -0.021 |
| E11 · Alcohol intake versus 10 years previously<br>More nowadays vs Less nowadays | ● | ● | 0.63 | 0.54 | 1.13 | 1.27 | -0.153 | +0.115 |
| E11 · Alcohol intake versus 10 years previously<br>About the same vs Less nowadays | ● | ● | 0.63 | 0.55 | 1.13 | 1.25 | -0.130 | +0.100 |
| E11 · Pack years of smoking<br>P90 vs P10 | ● | ● | 0.56 | 0.63 | 1.22 | 1.14 | +0.116 | -0.072 |
| E11 · Pack years adult smoking as proportion of life span…<br>P90 vs P10 | ● | ● | 0.56 | 0.66 | 1.21 | 1.11 | +0.157 | -0.085 |
| E11 · Reason for reducing amount of alcohol drunk<br>Illness or ill health vs Other reason | ● | ● | 0.61 | 0.85 | 1.18 | 0.94 | +0.334 | -0.235 |
| E11 · Reason for reducing amount of alcohol drunk<br>Doctor's advice vs Other reason | ● | ● | 0.61 | 0.84 | 1.18 | 0.98 | +0.326 | -0.189 |
| E11 · Reason for reducing amount of alcohol drunk<br>Health precaution vs Other reason | ● | ● | 0.61 | 0.60 | 1.18 | 1.15 | -0.002 | -0.029 |
| E11 · Reason for reducing amount of alcohol drunk<br>Financial reasons vs Other reason | ● | ● | 0.61 | 0.72 | 1.18 | 1.17 | +0.174 | -0.013 |
| E11 · Number of cigarettes previously smoked daily<br>P90 vs P10 | · | ● | 0.58 | 0.63 | 1.21 | 1.11 | +0.086 | -0.083 |
| E11 · Health satisfaction<br>Extremely happy vs Moderately happy | · | ● | 0.65 | 0.76 | 1.19 | 1.47 | +0.159 | +0.208 |
| E11 · Health satisfaction<br>Very happy vs Moderately happy | · | ● | 0.65 | 0.51 | 1.19 | 1.52 | -0.247 | +0.238 |
| E11 · Health satisfaction<br>Moderately unhappy vs Moderately happy | · | ● | 0.65 | 0.76 | 1.19 | 1.05 | +0.157 | -0.127 |
| E11 · Health satisfaction<br>Very unhappy vs Moderately happy | · | ● | 0.65 | 0.90 | 1.19 | 1.07 | +0.325 | -0.110 |



**Supplementary Fig. S22. Disease associations across behavioural context (continued, page 4 of 17).**
Rows show additional behavioural contrasts. The first four columns give hazard ratios at reference and compared levels; the last two give differences in log(HR). Dots in S/H identify Bonferroni-significant parent interactions; × denotes an unavailable estimate.

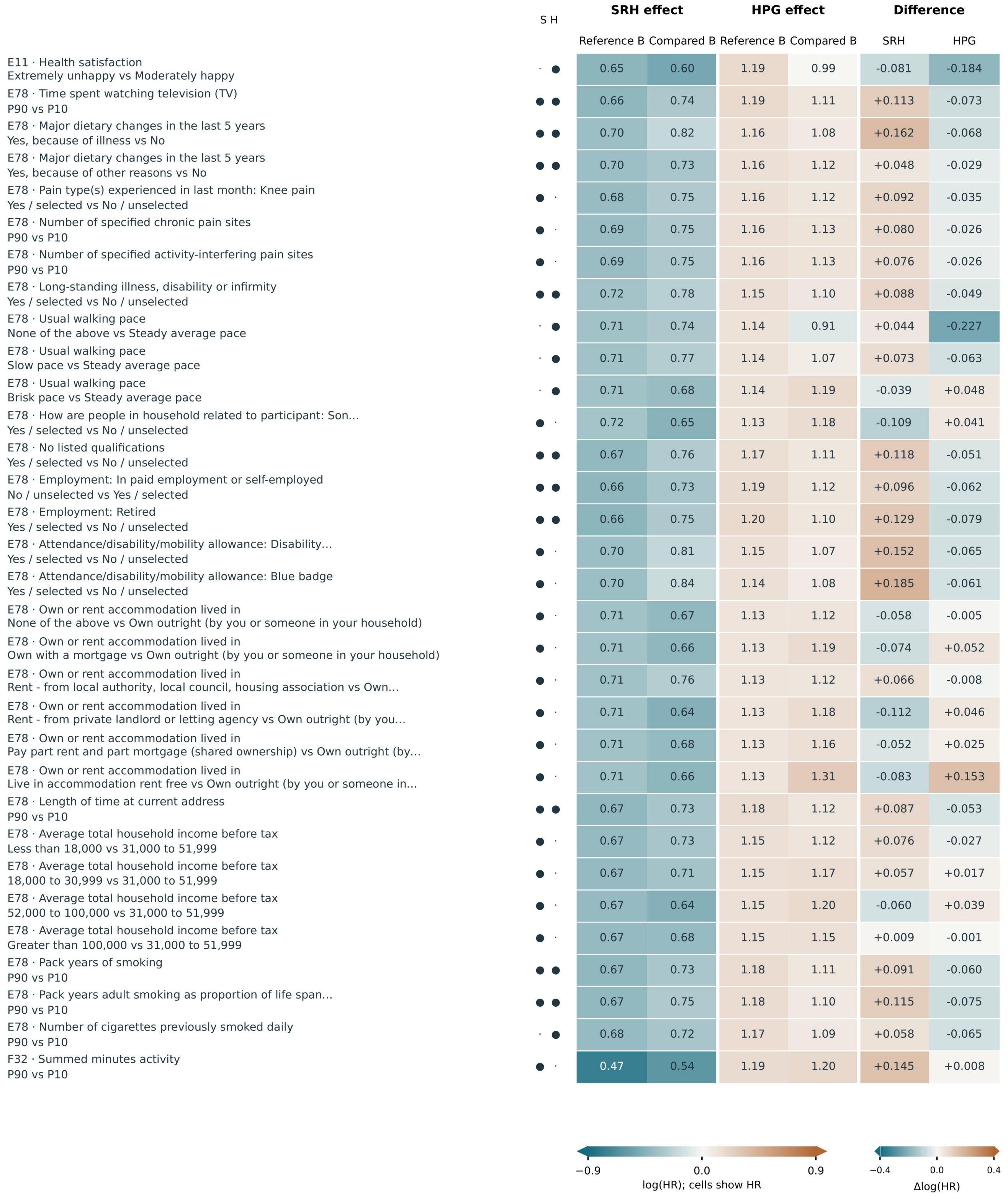

| | S | H | SRH effect | | HPG effect | | Difference | |
|---|---|---|---|---|---|---|---|---|
| | | | Reference B | Compared B | Reference B | Compared B | SRH | HPG |
| E11 · Health satisfaction<br>Extremely unhappy vs Moderately happy | · | ● | 0.65 | 0.60 | 1.19 | 0.99 | -0.081 | -0.184 |
| E78 · Time spent watching television (TV)<br>P90 vs P10 | ● | ● | 0.66 | 0.74 | 1.19 | 1.11 | +0.113 | -0.073 |
| E78 · Major dietary changes in the last 5 years<br>Yes, because of illness vs No | ● | ● | 0.70 | 0.82 | 1.16 | 1.08 | +0.162 | -0.068 |
| E78 · Major dietary changes in the last 5 years<br>Yes, because of other reasons vs No | ● | ● | 0.70 | 0.73 | 1.16 | 1.12 | +0.048 | -0.029 |
| E78 · Pain type(s) experienced in last month: Knee pain<br>Yes / selected vs No / unselected | ● | · | 0.68 | 0.75 | 1.16 | 1.12 | +0.092 | -0.035 |
| E78 · Number of specified chronic pain sites<br>P90 vs P10 | ● | · | 0.69 | 0.75 | 1.16 | 1.13 | +0.080 | -0.026 |
| E78 · Number of specified activity-interfering pain sites<br>P90 vs P10 | ● | · | 0.69 | 0.75 | 1.16 | 1.13 | +0.076 | -0.026 |
| E78 · Long-standing illness, disability or infirmity<br>Yes / selected vs No / unselected | ● | ● | 0.72 | 0.78 | 1.15 | 1.10 | +0.088 | -0.049 |
| E78 · Usual walking pace<br>None of the above vs Steady average pace | · | ● | 0.71 | 0.74 | 1.14 | 0.91 | +0.044 | -0.227 |
| E78 · Usual walking pace<br>Slow pace vs Steady average pace | · | ● | 0.71 | 0.77 | 1.14 | 1.07 | +0.073 | -0.063 |
| E78 · Usual walking pace<br>Brisk pace vs Steady average pace | · | ● | 0.71 | 0.68 | 1.14 | 1.19 | -0.039 | +0.048 |
| E78 · How are people in household related to participant: Son…<br>Yes / selected vs No / unselected | ● | · | 0.72 | 0.65 | 1.13 | 1.18 | -0.109 | +0.041 |
| E78 · No listed qualifications<br>Yes / selected vs No / unselected | ● | ● | 0.67 | 0.76 | 1.17 | 1.11 | +0.118 | -0.051 |
| E78 · Employment: In paid employment or self-employed<br>No / unselected vs Yes / selected | ● | ● | 0.66 | 0.73 | 1.19 | 1.12 | +0.096 | -0.062 |
| E78 · Employment: Retired<br>Yes / selected vs No / unselected | ● | ● | 0.66 | 0.75 | 1.20 | 1.10 | +0.129 | -0.079 |
| E78 · Attendance/disability/mobility allowance: Disability…<br>Yes / selected vs No / unselected | ● | · | 0.70 | 0.81 | 1.15 | 1.07 | +0.152 | -0.065 |
| E78 · Attendance/disability/mobility allowance: Blue badge<br>Yes / selected vs No / unselected | ● | · | 0.70 | 0.84 | 1.14 | 1.08 | +0.185 | -0.061 |
| E78 · Own or rent accommodation lived in<br>None of the above vs Own outright (by you or someone in your household) | ● | · | 0.71 | 0.67 | 1.13 | 1.12 | -0.058 | -0.005 |
| E78 · Own or rent accommodation lived in<br>Own with a mortgage vs Own outright (by you or someone in your household) | ● | · | 0.71 | 0.66 | 1.13 | 1.19 | -0.074 | +0.052 |
| E78 · Own or rent accommodation lived in<br>Rent - from local authority, local council, housing association vs Own… | ● | · | 0.71 | 0.76 | 1.13 | 1.12 | +0.066 | -0.008 |
| E78 · Own or rent accommodation lived in<br>Rent - from private landlord or letting agency vs Own outright (by you… | ● | · | 0.71 | 0.64 | 1.13 | 1.18 | -0.112 | +0.046 |
| E78 · Own or rent accommodation lived in<br>Pay part rent and part mortgage (shared ownership) vs Own outright (by… | ● | · | 0.71 | 0.68 | 1.13 | 1.16 | -0.052 | +0.025 |
| E78 · Own or rent accommodation lived in<br>Live in accommodation rent free vs Own outright (by you or someone in… | ● | · | 0.71 | 0.66 | 1.13 | 1.31 | -0.083 | +0.153 |
| E78 · Length of time at current address<br>P90 vs P10 | ● | ● | 0.67 | 0.73 | 1.18 | 1.12 | +0.087 | -0.053 |
| E78 · Average total household income before tax<br>Less than 18,000 vs 31,000 to 51,999 | ● | · | 0.67 | 0.73 | 1.15 | 1.12 | +0.076 | -0.027 |
| E78 · Average total household income before tax<br>18,000 to 30,999 vs 31,000 to 51,999 | ● | · | 0.67 | 0.71 | 1.15 | 1.17 | +0.057 | +0.017 |
| E78 · Average total household income before tax<br>52,000 to 100,000 vs 31,000 to 51,999 | ● | · | 0.67 | 0.64 | 1.15 | 1.20 | -0.060 | +0.039 |
| E78 · Average total household income before tax<br>Greater than 100,000 vs 31,000 to 51,999 | ● | · | 0.67 | 0.68 | 1.15 | 1.15 | +0.009 | -0.001 |
| E78 · Pack years of smoking<br>P90 vs P10 | ● | ● | 0.67 | 0.73 | 1.18 | 1.11 | +0.091 | -0.060 |
| E78 · Pack years adult smoking as proportion of life span…<br>P90 vs P10 | ● | ● | 0.67 | 0.75 | 1.18 | 1.10 | +0.115 | -0.075 |
| E78 · Number of cigarettes previously smoked daily<br>P90 vs P10 | · | ● | 0.68 | 0.72 | 1.17 | 1.09 | +0.058 | -0.065 |
| F32 · Summed minutes activity<br>P90 vs P10 | ● | · | 0.47 | 0.54 | 1.19 | 1.20 | +0.145 | +0.008 |



**Supplementary Fig. S22. Disease associations across behavioural context (continued, page 5 of 17).**
Rows show additional behavioural contrasts. The first four columns give hazard ratios at reference and compared levels; the last two give differences in log(HR). Dots in S/H identify Bonferroni-significant parent interactions; × denotes an unavailable estimate.

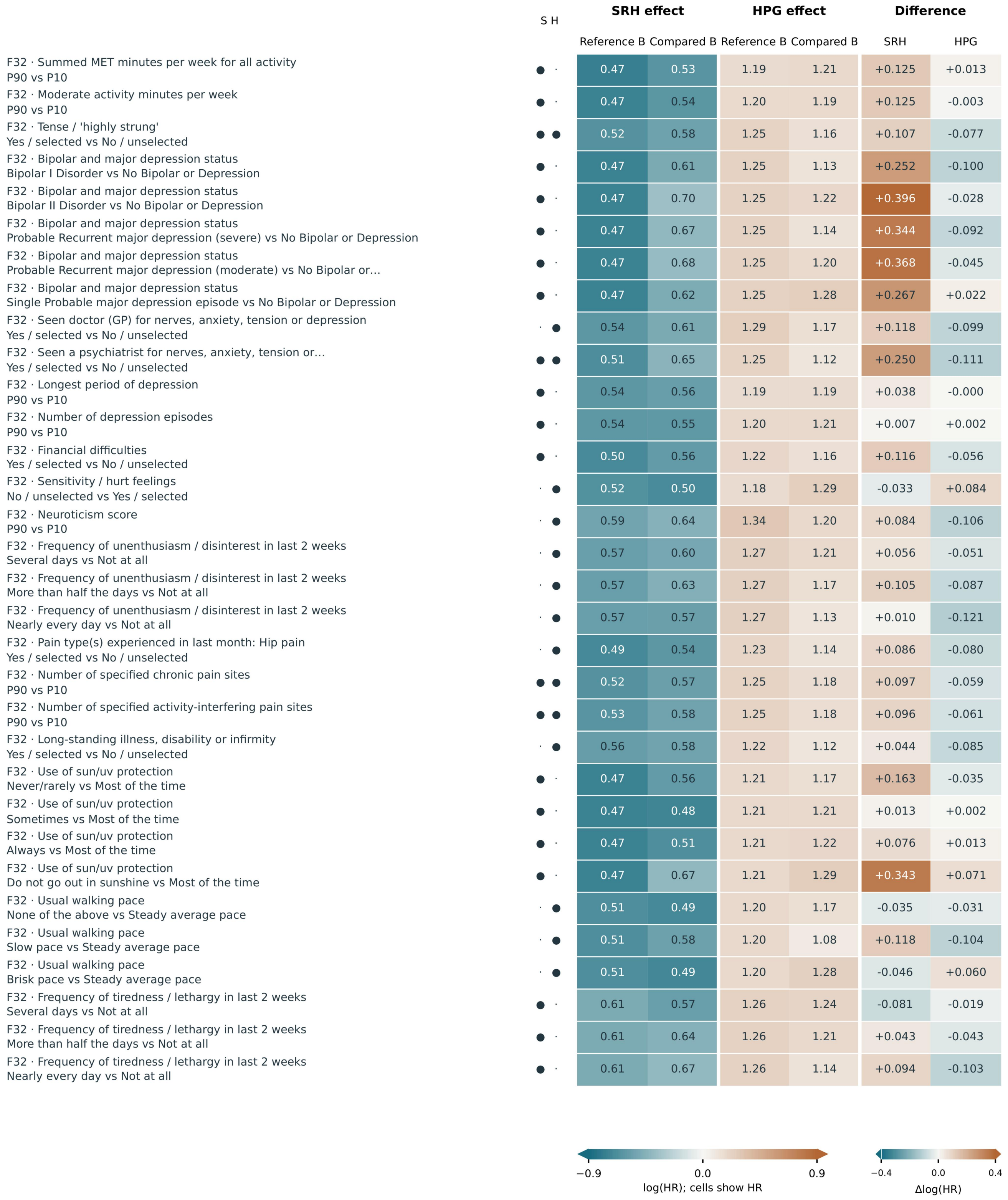

| | S | H | SRH effect | | HPG effect | | Difference | |
|---|---|---|---|---|---|---|---|---|
| | | | Reference B | Compared B | Reference B | Compared B | SRH | HPG |
| F32 · Summed MET minutes per week for all activity<br>P90 vs P10 | ● | · | 0.47 | 0.53 | 1.19 | 1.21 | +0.125 | +0.013 |
| F32 · Moderate activity minutes per week<br>P90 vs P10 | ● | · | 0.47 | 0.54 | 1.20 | 1.19 | +0.125 | -0.003 |
| F32 · Tense / 'highly strung'<br>Yes / selected vs No / unselected | ● | ● | 0.52 | 0.58 | 1.25 | 1.16 | +0.107 | -0.077 |
| F32 · Bipolar and major depression status<br>Bipolar I Disorder vs No Bipolar or Depression | ● | · | 0.47 | 0.61 | 1.25 | 1.13 | +0.252 | -0.100 |
| F32 · Bipolar and major depression status<br>Bipolar II Disorder vs No Bipolar or Depression | ● | · | 0.47 | 0.70 | 1.25 | 1.22 | +0.396 | -0.028 |
| F32 · Bipolar and major depression status<br>Probable Recurrent major depression (severe) vs No Bipolar or Depression | ● | · | 0.47 | 0.67 | 1.25 | 1.14 | +0.344 | -0.092 |
| F32 · Bipolar and major depression status<br>Probable Recurrent major depression (moderate) vs No Bipolar or… | ● | · | 0.47 | 0.68 | 1.25 | 1.20 | +0.368 | -0.045 |
| F32 · Bipolar and major depression status<br>Single Probable major depression episode vs No Bipolar or Depression | ● | · | 0.47 | 0.62 | 1.25 | 1.28 | +0.267 | +0.022 |
| F32 · Seen doctor (GP) for nerves, anxiety, tension or depression<br>Yes / selected vs No / unselected | · | ● | 0.54 | 0.61 | 1.29 | 1.17 | +0.118 | -0.099 |
| F32 · Seen a psychiatrist for nerves, anxiety, tension or…<br>Yes / selected vs No / unselected | ● | ● | 0.51 | 0.65 | 1.25 | 1.12 | +0.250 | -0.111 |
| F32 · Longest period of depression<br>P90 vs P10 | ● | · | 0.54 | 0.56 | 1.19 | 1.19 | +0.038 | -0.000 |
| F32 · Number of depression episodes<br>P90 vs P10 | ● | · | 0.54 | 0.55 | 1.20 | 1.21 | +0.007 | +0.002 |
| F32 · Financial difficulties<br>Yes / selected vs No / unselected | ● | · | 0.50 | 0.56 | 1.22 | 1.16 | +0.116 | -0.056 |
| F32 · Sensitivity / hurt feelings<br>No / unselected vs Yes / selected | · | ● | 0.52 | 0.50 | 1.18 | 1.29 | -0.033 | +0.084 |
| F32 · Neuroticism score<br>P90 vs P10 | · | ● | 0.59 | 0.64 | 1.34 | 1.20 | +0.084 | -0.106 |
| F32 · Frequency of unenthusiasm / disinterest in last 2 weeks<br>Several days vs Not at all | · | ● | 0.57 | 0.60 | 1.27 | 1.21 | +0.056 | -0.051 |
| F32 · Frequency of unenthusiasm / disinterest in last 2 weeks<br>More than half the days vs Not at all | · | ● | 0.57 | 0.63 | 1.27 | 1.17 | +0.105 | -0.087 |
| F32 · Frequency of unenthusiasm / disinterest in last 2 weeks<br>Nearly every day vs Not at all | · | ● | 0.57 | 0.57 | 1.27 | 1.13 | +0.010 | -0.121 |
| F32 · Pain type(s) experienced in last month: Hip pain<br>Yes / selected vs No / unselected | · | ● | 0.49 | 0.54 | 1.23 | 1.14 | +0.086 | -0.080 |
| F32 · Number of specified chronic pain sites<br>P90 vs P10 | ● | ● | 0.52 | 0.57 | 1.25 | 1.18 | +0.097 | -0.059 |
| F32 · Number of specified activity-interfering pain sites<br>P90 vs P10 | ● | ● | 0.53 | 0.58 | 1.25 | 1.18 | +0.096 | -0.061 |
| F32 · Long-standing illness, disability or infirmity<br>Yes / selected vs No / unselected | · | ● | 0.56 | 0.58 | 1.22 | 1.12 | +0.044 | -0.085 |
| F32 · Use of sun/uv protection<br>Never/rarely vs Most of the time | ● | · | 0.47 | 0.56 | 1.21 | 1.17 | +0.163 | -0.035 |
| F32 · Use of sun/uv protection<br>Sometimes vs Most of the time | ● | · | 0.47 | 0.48 | 1.21 | 1.21 | +0.013 | +0.002 |
| F32 · Use of sun/uv protection<br>Always vs Most of the time | ● | · | 0.47 | 0.51 | 1.21 | 1.22 | +0.076 | +0.013 |
| F32 · Use of sun/uv protection<br>Do not go out in sunshine vs Most of the time | ● | · | 0.47 | 0.67 | 1.21 | 1.29 | +0.343 | +0.071 |
| F32 · Usual walking pace<br>None of the above vs Steady average pace | · | ● | 0.51 | 0.49 | 1.20 | 1.17 | -0.035 | -0.031 |
| F32 · Usual walking pace<br>Slow pace vs Steady average pace | · | ● | 0.51 | 0.58 | 1.20 | 1.08 | +0.118 | -0.104 |
| F32 · Usual walking pace<br>Brisk pace vs Steady average pace | · | ● | 0.51 | 0.49 | 1.20 | 1.28 | -0.046 | +0.060 |
| F32 · Frequency of tiredness / lethargy in last 2 weeks<br>Several days vs Not at all | ● | · | 0.61 | 0.57 | 1.26 | 1.24 | -0.081 | -0.019 |
| F32 · Frequency of tiredness / lethargy in last 2 weeks<br>More than half the days vs Not at all | ● | · | 0.61 | 0.64 | 1.26 | 1.21 | +0.043 | -0.043 |
| F32 · Frequency of tiredness / lethargy in last 2 weeks<br>Nearly every day vs Not at all | ● | · | 0.61 | 0.67 | 1.26 | 1.14 | +0.094 | -0.103 |



**Supplementary Fig. S22. Disease associations across behavioural context (continued, page 6 of 17).**
Rows show additional behavioural contrasts. The first four columns give hazard ratios at reference and compared levels; the last two give differences in log(HR). Dots in S/H identify Bonferroni-significant parent interactions; × denotes an unavailable estimate.

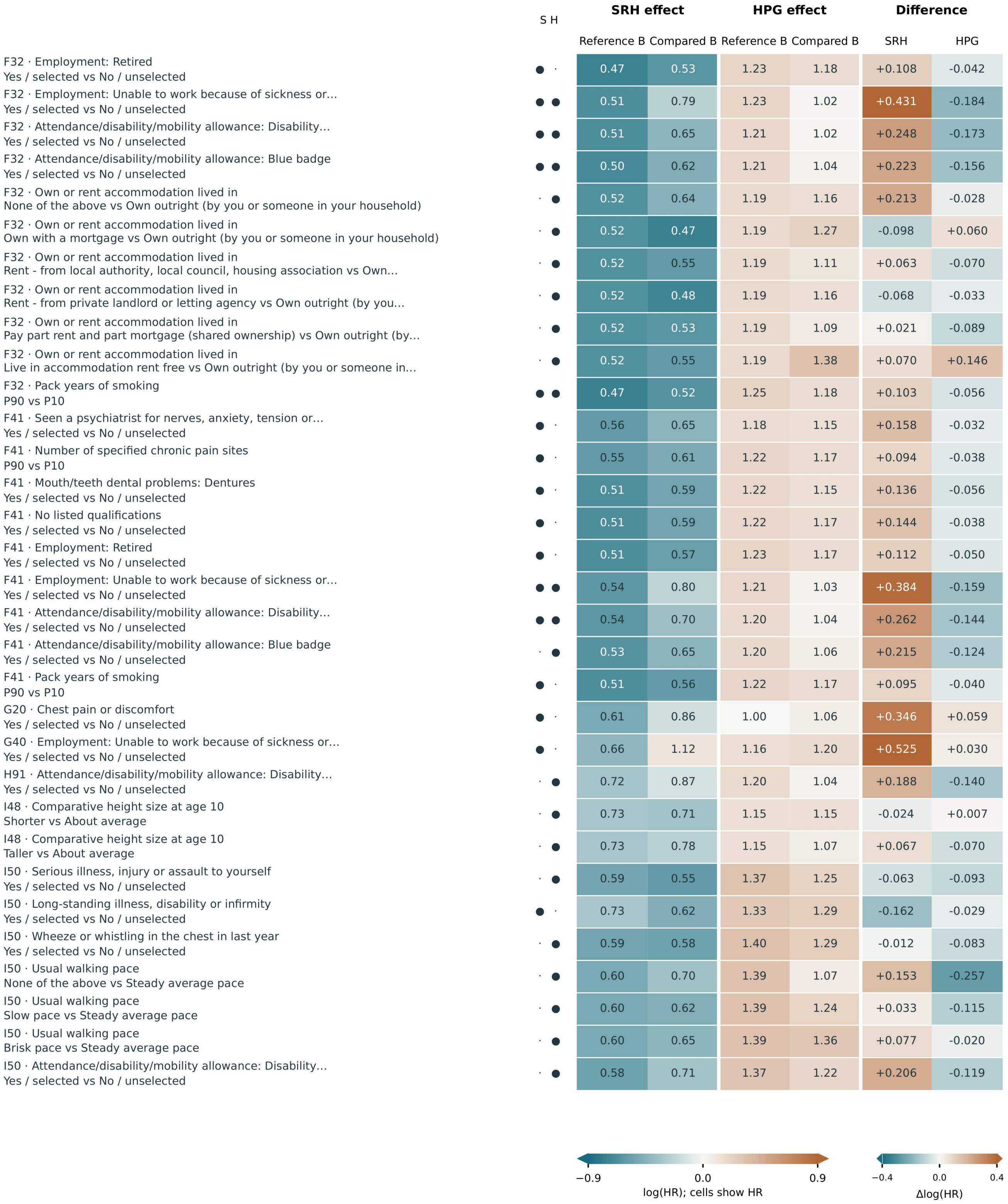

| | S | H | **SRH effect** | | **HPG effect** | | **Difference** | |
|---|---|---|---|---|---|---|---|---|
| | | | Reference B | Compared B | Reference B | Compared B | SRH | HPG |
| F32 · Employment: Retired<br>Yes / selected vs No / unselected | ● | · | 0.47 | 0.53 | 1.23 | 1.18 | +0.108 | -0.042 |
| F32 · Employment: Unable to work because of sickness or…<br>Yes / selected vs No / unselected | ● | ● | 0.51 | 0.79 | 1.23 | 1.02 | +0.431 | -0.184 |
| F32 · Attendance/disability/mobility allowance: Disability…<br>Yes / selected vs No / unselected | ● | ● | 0.51 | 0.65 | 1.21 | 1.02 | +0.248 | -0.173 |
| F32 · Attendance/disability/mobility allowance: Blue badge<br>Yes / selected vs No / unselected | ● | ● | 0.50 | 0.62 | 1.21 | 1.04 | +0.223 | -0.156 |
| F32 · Own or rent accommodation lived in<br>None of the above vs Own outright (by you or someone in your household) | · | ● | 0.52 | 0.64 | 1.19 | 1.16 | +0.213 | -0.028 |
| F32 · Own or rent accommodation lived in<br>Own with a mortgage vs Own outright (by you or someone in your household) | · | ● | 0.52 | 0.47 | 1.19 | 1.27 | -0.098 | +0.060 |
| F32 · Own or rent accommodation lived in<br>Rent - from local authority, local council, housing association vs Own… | · | ● | 0.52 | 0.55 | 1.19 | 1.11 | +0.063 | -0.070 |
| F32 · Own or rent accommodation lived in<br>Rent - from private landlord or letting agency vs Own outright (by you… | · | ● | 0.52 | 0.48 | 1.19 | 1.16 | -0.068 | -0.033 |
| F32 · Own or rent accommodation lived in<br>Pay part rent and part mortgage (shared ownership) vs Own outright (by… | · | ● | 0.52 | 0.53 | 1.19 | 1.09 | +0.021 | -0.089 |
| F32 · Own or rent accommodation lived in<br>Live in accommodation rent free vs Own outright (by you or someone in… | · | ● | 0.52 | 0.55 | 1.19 | 1.38 | +0.070 | +0.146 |
| F32 · Pack years of smoking<br>P90 vs P10 | ● | ● | 0.47 | 0.52 | 1.25 | 1.18 | +0.103 | -0.056 |
| F41 · Seen a psychiatrist for nerves, anxiety, tension or…<br>Yes / selected vs No / unselected | ● | · | 0.56 | 0.65 | 1.18 | 1.15 | +0.158 | -0.032 |
| F41 · Number of specified chronic pain sites<br>P90 vs P10 | ● | · | 0.55 | 0.61 | 1.22 | 1.17 | +0.094 | -0.038 |
| F41 · Mouth/teeth dental problems: Dentures<br>Yes / selected vs No / unselected | ● | · | 0.51 | 0.59 | 1.22 | 1.15 | +0.136 | -0.056 |
| F41 · No listed qualifications<br>Yes / selected vs No / unselected | ● | · | 0.51 | 0.59 | 1.22 | 1.17 | +0.144 | -0.038 |
| F41 · Employment: Retired<br>Yes / selected vs No / unselected | ● | · | 0.51 | 0.57 | 1.23 | 1.17 | +0.112 | -0.050 |
| F41 · Employment: Unable to work because of sickness or…<br>Yes / selected vs No / unselected | ● | ● | 0.54 | 0.80 | 1.21 | 1.03 | +0.384 | -0.159 |
| F41 · Attendance/disability/mobility allowance: Disability…<br>Yes / selected vs No / unselected | ● | ● | 0.54 | 0.70 | 1.20 | 1.04 | +0.262 | -0.144 |
| F41 · Attendance/disability/mobility allowance: Blue badge<br>Yes / selected vs No / unselected | · | ● | 0.53 | 0.65 | 1.20 | 1.06 | +0.215 | -0.124 |
| F41 · Pack years of smoking<br>P90 vs P10 | ● | · | 0.51 | 0.56 | 1.22 | 1.17 | +0.095 | -0.040 |
| G20 · Chest pain or discomfort<br>Yes / selected vs No / unselected | ● | · | 0.61 | 0.86 | 1.00 | 1.06 | +0.346 | +0.059 |
| G40 · Employment: Unable to work because of sickness or…<br>Yes / selected vs No / unselected | ● | · | 0.66 | 1.12 | 1.16 | 1.20 | +0.525 | +0.030 |
| H91 · Attendance/disability/mobility allowance: Disability…<br>Yes / selected vs No / unselected | · | ● | 0.72 | 0.87 | 1.20 | 1.04 | +0.188 | -0.140 |
| I48 · Comparative height size at age 10<br>Shorter vs About average | · | ● | 0.73 | 0.71 | 1.15 | 1.15 | -0.024 | +0.007 |
| I48 · Comparative height size at age 10<br>Taller vs About average | · | ● | 0.73 | 0.78 | 1.15 | 1.07 | +0.067 | -0.070 |
| I50 · Serious illness, injury or assault to yourself<br>Yes / selected vs No / unselected | · | ● | 0.59 | 0.55 | 1.37 | 1.25 | -0.063 | -0.093 |
| I50 · Long-standing illness, disability or infirmity<br>Yes / selected vs No / unselected | ● | · | 0.73 | 0.62 | 1.33 | 1.29 | -0.162 | -0.029 |
| I50 · Wheeze or whistling in the chest in last year<br>Yes / selected vs No / unselected | · | ● | 0.59 | 0.58 | 1.40 | 1.29 | -0.012 | -0.083 |
| I50 · Usual walking pace<br>None of the above vs Steady average pace | · | ● | 0.60 | 0.70 | 1.39 | 1.07 | +0.153 | -0.257 |
| I50 · Usual walking pace<br>Slow pace vs Steady average pace | · | ● | 0.60 | 0.62 | 1.39 | 1.24 | +0.033 | -0.115 |
| I50 · Usual walking pace<br>Brisk pace vs Steady average pace | · | ● | 0.60 | 0.65 | 1.39 | 1.36 | +0.077 | -0.020 |
| I50 · Attendance/disability/mobility allowance: Disability…<br>Yes / selected vs No / unselected | · | ● | 0.58 | 0.71 | 1.37 | 1.22 | +0.206 | -0.119 |



**Supplementary Fig. S22. Disease associations across behavioural context (continued, page 7 of 17).**
Rows show additional behavioural contrasts. The first four columns give hazard ratios at reference and compared levels; the last two give differences in log(HR). Dots in S/H identify Bonferroni-significant parent interactions; × denotes an unavailable estimate.

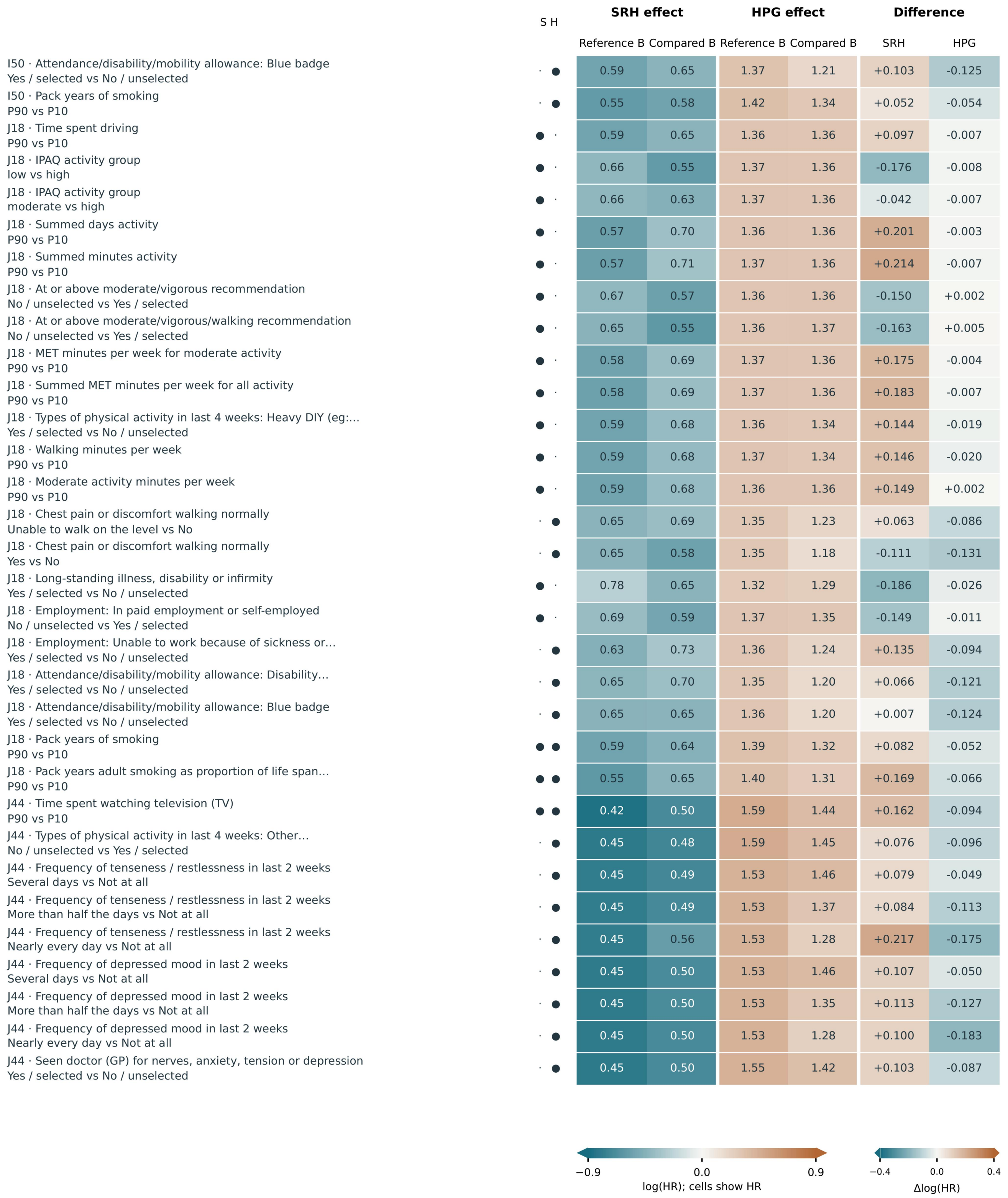

| | S | H | SRH effect | | HPG effect | | Difference | |
|---|---|---|---|---|---|---|---|---|
| | | | Reference B | Compared B | Reference B | Compared B | SRH | HPG |
| I50 · Attendance/disability/mobility allowance: Blue badge<br>Yes / selected vs No / unselected | · | ● | 0.59 | 0.65 | 1.37 | 1.21 | +0.103 | -0.125 |
| I50 · Pack years of smoking<br>P90 vs P10 | · | ● | 0.55 | 0.58 | 1.42 | 1.34 | +0.052 | -0.054 |
| J18 · Time spent driving<br>P90 vs P10 | ● | · | 0.59 | 0.65 | 1.36 | 1.36 | +0.097 | -0.007 |
| J18 · IPAQ activity group<br>low vs high | ● | · | 0.66 | 0.55 | 1.37 | 1.36 | -0.176 | -0.008 |
| J18 · IPAQ activity group<br>moderate vs high | ● | · | 0.66 | 0.63 | 1.37 | 1.36 | -0.042 | -0.007 |
| J18 · Summed days activity<br>P90 vs P10 | ● | · | 0.57 | 0.70 | 1.36 | 1.36 | +0.201 | -0.003 |
| J18 · Summed minutes activity<br>P90 vs P10 | ● | · | 0.57 | 0.71 | 1.37 | 1.36 | +0.214 | -0.007 |
| J18 · At or above moderate/vigorous recommendation<br>No / unselected vs Yes / selected | ● | · | 0.67 | 0.57 | 1.36 | 1.36 | -0.150 | +0.002 |
| J18 · At or above moderate/vigorous/walking recommendation<br>No / unselected vs Yes / selected | ● | · | 0.65 | 0.55 | 1.36 | 1.37 | -0.163 | +0.005 |
| J18 · MET minutes per week for moderate activity<br>P90 vs P10 | ● | · | 0.58 | 0.69 | 1.37 | 1.36 | +0.175 | -0.004 |
| J18 · Summed MET minutes per week for all activity<br>P90 vs P10 | ● | · | 0.58 | 0.69 | 1.37 | 1.36 | +0.183 | -0.007 |
| J18 · Types of physical activity in last 4 weeks: Heavy DIY (eg:…<br>Yes / selected vs No / unselected | ● | · | 0.59 | 0.68 | 1.36 | 1.34 | +0.144 | -0.019 |
| J18 · Walking minutes per week<br>P90 vs P10 | ● | · | 0.59 | 0.68 | 1.37 | 1.34 | +0.146 | -0.020 |
| J18 · Moderate activity minutes per week<br>P90 vs P10 | ● | · | 0.59 | 0.68 | 1.36 | 1.36 | +0.149 | +0.002 |
| J18 · Chest pain or discomfort walking normally<br>Unable to walk on the level vs No | · | ● | 0.65 | 0.69 | 1.35 | 1.23 | +0.063 | -0.086 |
| J18 · Chest pain or discomfort walking normally<br>Yes vs No | · | ● | 0.65 | 0.58 | 1.35 | 1.18 | -0.111 | -0.131 |
| J18 · Long-standing illness, disability or infirmity<br>Yes / selected vs No / unselected | ● | · | 0.78 | 0.65 | 1.32 | 1.29 | -0.186 | -0.026 |
| J18 · Employment: In paid employment or self-employed<br>No / unselected vs Yes / selected | ● | · | 0.69 | 0.59 | 1.37 | 1.35 | -0.149 | -0.011 |
| J18 · Employment: Unable to work because of sickness or…<br>Yes / selected vs No / unselected | · | ● | 0.63 | 0.73 | 1.36 | 1.24 | +0.135 | -0.094 |
| J18 · Attendance/disability/mobility allowance: Disability…<br>Yes / selected vs No / unselected | · | ● | 0.65 | 0.70 | 1.35 | 1.20 | +0.066 | -0.121 |
| J18 · Attendance/disability/mobility allowance: Blue badge<br>Yes / selected vs No / unselected | · | ● | 0.65 | 0.65 | 1.36 | 1.20 | +0.007 | -0.124 |
| J18 · Pack years of smoking<br>P90 vs P10 | ● | ● | 0.59 | 0.64 | 1.39 | 1.32 | +0.082 | -0.052 |
| J18 · Pack years adult smoking as proportion of life span…<br>P90 vs P10 | ● | ● | 0.55 | 0.65 | 1.40 | 1.31 | +0.169 | -0.066 |
| J44 · Time spent watching television (TV)<br>P90 vs P10 | ● | ● | 0.42 | 0.50 | 1.59 | 1.44 | +0.162 | -0.094 |
| J44 · Types of physical activity in last 4 weeks: Other…<br>No / unselected vs Yes / selected | · | ● | 0.45 | 0.48 | 1.59 | 1.45 | +0.076 | -0.096 |
| J44 · Frequency of tenseness / restlessness in last 2 weeks<br>Several days vs Not at all | · | ● | 0.45 | 0.49 | 1.53 | 1.46 | +0.079 | -0.049 |
| J44 · Frequency of tenseness / restlessness in last 2 weeks<br>More than half the days vs Not at all | · | ● | 0.45 | 0.49 | 1.53 | 1.37 | +0.084 | -0.113 |
| J44 · Frequency of tenseness / restlessness in last 2 weeks<br>Nearly every day vs Not at all | · | ● | 0.45 | 0.56 | 1.53 | 1.28 | +0.217 | -0.175 |
| J44 · Frequency of depressed mood in last 2 weeks<br>Several days vs Not at all | · | ● | 0.45 | 0.50 | 1.53 | 1.46 | +0.107 | -0.050 |
| J44 · Frequency of depressed mood in last 2 weeks<br>More than half the days vs Not at all | · | ● | 0.45 | 0.50 | 1.53 | 1.35 | +0.113 | -0.127 |
| J44 · Frequency of depressed mood in last 2 weeks<br>Nearly every day vs Not at all | · | ● | 0.45 | 0.50 | 1.53 | 1.28 | +0.100 | -0.183 |
| J44 · Seen doctor (GP) for nerves, anxiety, tension or depression<br>Yes / selected vs No / unselected | · | ● | 0.45 | 0.50 | 1.55 | 1.42 | +0.103 | -0.087 |



**Supplementary Fig. S22. Disease associations across behavioural context (continued, page 8 of 17).**
Rows show additional behavioural contrasts. The first four columns give hazard ratios at reference and compared levels; the last two give differences in log(HR). Dots in S/H identify Bonferroni-significant parent interactions; × denotes an unavailable estimate.

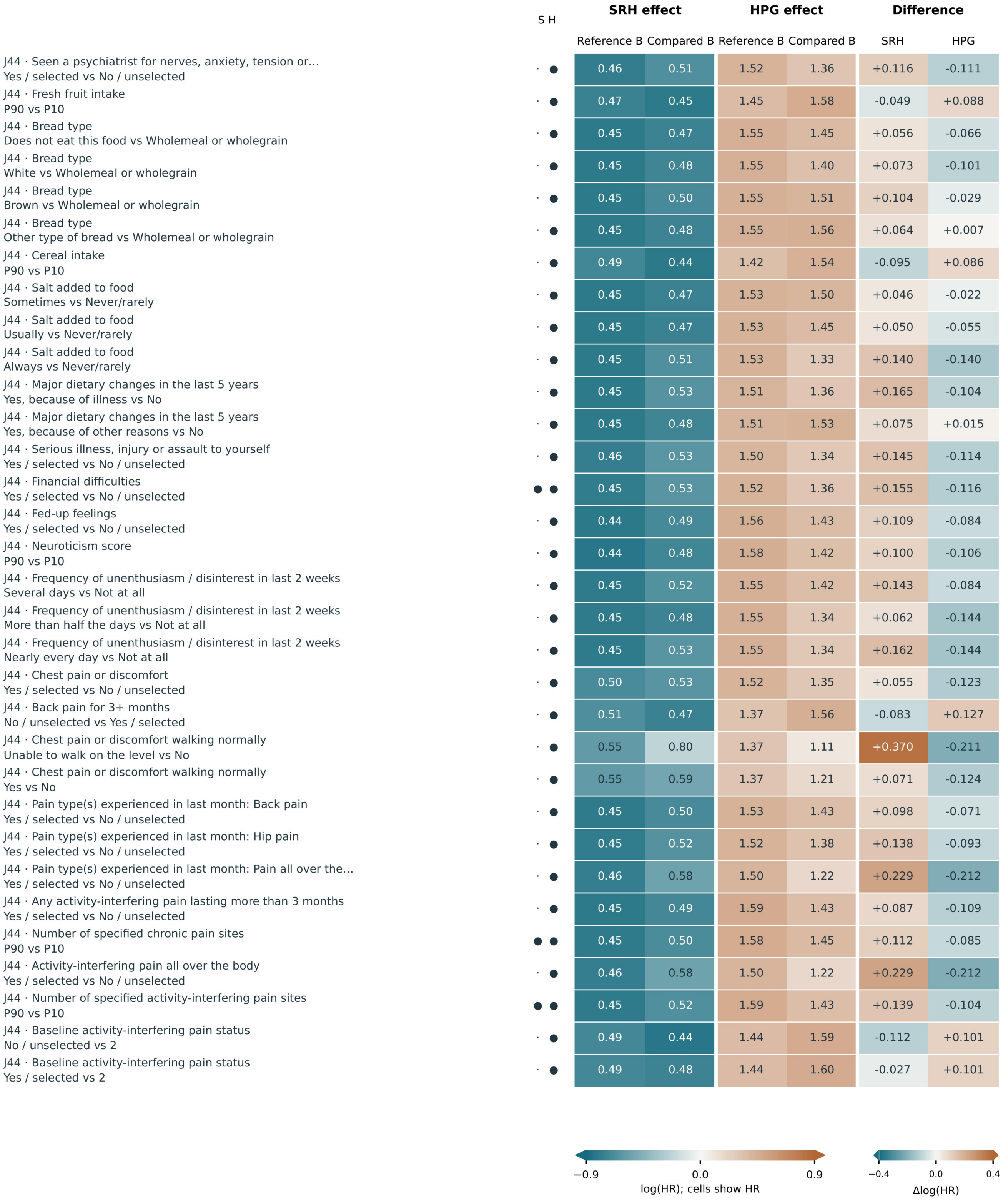


| | S | H | SRH effect | | HPG effect | | Difference | |
|---|---|---|---|---|---|---|---|---|
| | | | Reference B | Compared B | Reference B | Compared B | SRH | HPG |
| J44 · Seen a psychiatrist for nerves, anxiety, tension or…<br>Yes / selected vs No / unselected | · | ● | 0.46 | 0.51 | 1.52 | 1.36 | +0.116 | -0.111 |
| J44 · Fresh fruit intake<br>P90 vs P10 | · | ● | 0.47 | 0.45 | 1.45 | 1.58 | -0.049 | +0.088 |
| J44 · Bread type<br>Does not eat this food vs Wholemeal or wholegrain | · | ● | 0.45 | 0.47 | 1.55 | 1.45 | +0.056 | -0.066 |
| J44 · Bread type<br>White vs Wholemeal or wholegrain | · | ● | 0.45 | 0.48 | 1.55 | 1.40 | +0.073 | -0.101 |
| J44 · Bread type<br>Brown vs Wholemeal or wholegrain | · | ● | 0.45 | 0.50 | 1.55 | 1.51 | +0.104 | -0.029 |
| J44 · Bread type<br>Other type of bread vs Wholemeal or wholegrain | · | ● | 0.45 | 0.48 | 1.55 | 1.56 | +0.064 | +0.007 |
| J44 · Cereal intake<br>P90 vs P10 | · | ● | 0.49 | 0.44 | 1.42 | 1.54 | -0.095 | +0.086 |
| J44 · Salt added to food<br>Sometimes vs Never/rarely | · | ● | 0.45 | 0.47 | 1.53 | 1.50 | +0.046 | -0.022 |
| J44 · Salt added to food<br>Usually vs Never/rarely | · | ● | 0.45 | 0.47 | 1.53 | 1.45 | +0.050 | -0.055 |
| J44 · Salt added to food<br>Always vs Never/rarely | · | ● | 0.45 | 0.51 | 1.53 | 1.33 | +0.140 | -0.140 |
| J44 · Major dietary changes in the last 5 years<br>Yes, because of illness vs No | · | ● | 0.45 | 0.53 | 1.51 | 1.36 | +0.165 | -0.104 |
| J44 · Major dietary changes in the last 5 years<br>Yes, because of other reasons vs No | · | ● | 0.45 | 0.48 | 1.51 | 1.53 | +0.075 | +0.015 |
| J44 · Serious illness, injury or assault to yourself<br>Yes / selected vs No / unselected | · | ● | 0.46 | 0.53 | 1.50 | 1.34 | +0.145 | -0.114 |
| J44 · Financial difficulties<br>Yes / selected vs No / unselected | ● | ● | 0.45 | 0.53 | 1.52 | 1.36 | +0.155 | -0.116 |
| J44 · Fed-up feelings<br>Yes / selected vs No / unselected | · | ● | 0.44 | 0.49 | 1.56 | 1.43 | +0.109 | -0.084 |
| J44 · Neuroticism score<br>P90 vs P10 | · | ● | 0.44 | 0.48 | 1.58 | 1.42 | +0.100 | -0.106 |
| J44 · Frequency of unenthusiasm / disinterest in last 2 weeks<br>Several days vs Not at all | · | ● | 0.45 | 0.52 | 1.55 | 1.42 | +0.143 | -0.084 |
| J44 · Frequency of unenthusiasm / disinterest in last 2 weeks<br>More than half the days vs Not at all | · | ● | 0.45 | 0.48 | 1.55 | 1.34 | +0.062 | -0.144 |
| J44 · Frequency of unenthusiasm / disinterest in last 2 weeks<br>Nearly every day vs Not at all | · | ● | 0.45 | 0.53 | 1.55 | 1.34 | +0.162 | -0.144 |
| J44 · Chest pain or discomfort<br>Yes / selected vs No / unselected | · | ● | 0.50 | 0.53 | 1.52 | 1.35 | +0.055 | -0.123 |
| J44 · Back pain for 3+ months<br>No / unselected vs Yes / selected | · | ● | 0.51 | 0.47 | 1.37 | 1.56 | -0.083 | +0.127 |
| J44 · Chest pain or discomfort walking normally<br>Unable to walk on the level vs No | · | ● | 0.55 | 0.80 | 1.37 | 1.11 | +0.370 | -0.211 |
| J44 · Chest pain or discomfort walking normally<br>Yes vs No | · | ● | 0.55 | 0.59 | 1.37 | 1.21 | +0.071 | -0.124 |
| J44 · Pain type(s) experienced in last month: Back pain<br>Yes / selected vs No / unselected | · | ● | 0.45 | 0.50 | 1.53 | 1.43 | +0.098 | -0.071 |
| J44 · Pain type(s) experienced in last month: Hip pain<br>Yes / selected vs No / unselected | · | ● | 0.45 | 0.52 | 1.52 | 1.38 | +0.138 | -0.093 |
| J44 · Pain type(s) experienced in last month: Pain all over the…<br>Yes / selected vs No / unselected | · | ● | 0.46 | 0.58 | 1.50 | 1.22 | +0.229 | -0.212 |
| J44 · Any activity-interfering pain lasting more than 3 months<br>Yes / selected vs No / unselected | · | ● | 0.45 | 0.49 | 1.59 | 1.43 | +0.087 | -0.109 |
| J44 · Number of specified chronic pain sites<br>P90 vs P10 | ● | ● | 0.45 | 0.50 | 1.58 | 1.45 | +0.112 | -0.085 |
| J44 · Activity-interfering pain all over the body<br>Yes / selected vs No / unselected | · | ● | 0.46 | 0.58 | 1.50 | 1.22 | +0.229 | -0.212 |
| J44 · Number of specified activity-interfering pain sites<br>P90 vs P10 | ● | ● | 0.45 | 0.52 | 1.59 | 1.43 | +0.139 | -0.104 |
| J44 · Baseline activity-interfering pain status<br>No / unselected vs 2 | · | ● | 0.49 | 0.44 | 1.44 | 1.59 | -0.112 | +0.101 |
| J44 · Baseline activity-interfering pain status<br>Yes / selected vs 2 | · | ● | 0.49 | 0.48 | 1.44 | 1.60 | -0.027 | +0.101 |

**Supplementary Fig. S22. Disease associations across behavioural context (continued, page 9 of 17).**
Rows show additional behavioural contrasts. The first four columns give hazard ratios at reference and compared levels; the last two give differences in log(HR). Dots in S/H identify Bonferroni-significant parent interactions; × denotes an unavailable estimate.

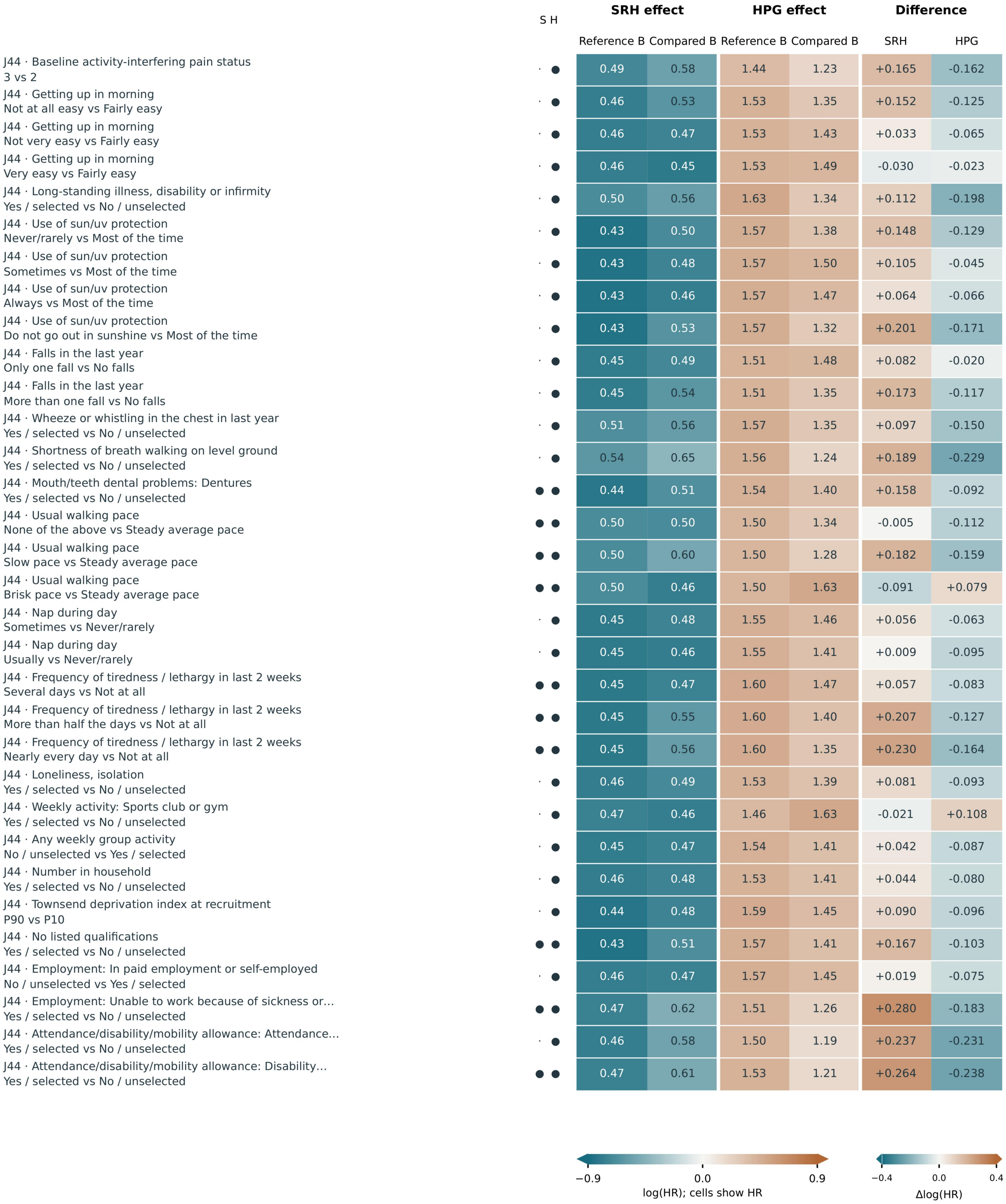

| | S | H | SRH effect | | HPG effect | | Difference | |
|---|---|---|---|---|---|---|---|---|
| | | | Reference B | Compared B | Reference B | Compared B | SRH | HPG |
| J44 · Baseline activity-interfering pain status<br>3 vs 2 | · | ● | 0.49 | 0.58 | 1.44 | 1.23 | +0.165 | -0.162 |
| J44 · Getting up in morning<br>Not at all easy vs Fairly easy | · | ● | 0.46 | 0.53 | 1.53 | 1.35 | +0.152 | -0.125 |
| J44 · Getting up in morning<br>Not very easy vs Fairly easy | · | ● | 0.46 | 0.47 | 1.53 | 1.43 | +0.033 | -0.065 |
| J44 · Getting up in morning<br>Very easy vs Fairly easy | · | ● | 0.46 | 0.45 | 1.53 | 1.49 | -0.030 | -0.023 |
| J44 · Long-standing illness, disability or infirmity<br>Yes / selected vs No / unselected | · | ● | 0.50 | 0.56 | 1.63 | 1.34 | +0.112 | -0.198 |
| J44 · Use of sun/uv protection<br>Never/rarely vs Most of the time | · | ● | 0.43 | 0.50 | 1.57 | 1.38 | +0.148 | -0.129 |
| J44 · Use of sun/uv protection<br>Sometimes vs Most of the time | · | ● | 0.43 | 0.48 | 1.57 | 1.50 | +0.105 | -0.045 |
| J44 · Use of sun/uv protection<br>Always vs Most of the time | · | ● | 0.43 | 0.46 | 1.57 | 1.47 | +0.064 | -0.066 |
| J44 · Use of sun/uv protection<br>Do not go out in sunshine vs Most of the time | · | ● | 0.43 | 0.53 | 1.57 | 1.32 | +0.201 | -0.171 |
| J44 · Falls in the last year<br>Only one fall vs No falls | · | ● | 0.45 | 0.49 | 1.51 | 1.48 | +0.082 | -0.020 |
| J44 · Falls in the last year<br>More than one fall vs No falls | · | ● | 0.45 | 0.54 | 1.51 | 1.35 | +0.173 | -0.117 |
| J44 · Wheeze or whistling in the chest in last year<br>Yes / selected vs No / unselected | · | ● | 0.51 | 0.56 | 1.57 | 1.35 | +0.097 | -0.150 |
| J44 · Shortness of breath walking on level ground<br>Yes / selected vs No / unselected | · | ● | 0.54 | 0.65 | 1.56 | 1.24 | +0.189 | -0.229 |
| J44 · Mouth/teeth dental problems: Dentures<br>Yes / selected vs No / unselected | ● | ● | 0.44 | 0.51 | 1.54 | 1.40 | +0.158 | -0.092 |
| J44 · Usual walking pace<br>None of the above vs Steady average pace | ● | ● | 0.50 | 0.50 | 1.50 | 1.34 | -0.005 | -0.112 |
| J44 · Usual walking pace<br>Slow pace vs Steady average pace | ● | ● | 0.50 | 0.60 | 1.50 | 1.28 | +0.182 | -0.159 |
| J44 · Usual walking pace<br>Brisk pace vs Steady average pace | ● | ● | 0.50 | 0.46 | 1.50 | 1.63 | -0.091 | +0.079 |
| J44 · Nap during day<br>Sometimes vs Never/rarely | · | ● | 0.45 | 0.48 | 1.55 | 1.46 | +0.056 | -0.063 |
| J44 · Nap during day<br>Usually vs Never/rarely | · | ● | 0.45 | 0.46 | 1.55 | 1.41 | +0.009 | -0.095 |
| J44 · Frequency of tiredness / lethargy in last 2 weeks<br>Several days vs Not at all | ● | ● | 0.45 | 0.47 | 1.60 | 1.47 | +0.057 | -0.083 |
| J44 · Frequency of tiredness / lethargy in last 2 weeks<br>More than half the days vs Not at all | ● | ● | 0.45 | 0.55 | 1.60 | 1.40 | +0.207 | -0.127 |
| J44 · Frequency of tiredness / lethargy in last 2 weeks<br>Nearly every day vs Not at all | ● | ● | 0.45 | 0.56 | 1.60 | 1.35 | +0.230 | -0.164 |
| J44 · Loneliness, isolation<br>Yes / selected vs No / unselected | · | ● | 0.46 | 0.49 | 1.53 | 1.39 | +0.081 | -0.093 |
| J44 · Weekly activity: Sports club or gym<br>Yes / selected vs No / unselected | · | ● | 0.47 | 0.46 | 1.46 | 1.63 | -0.021 | +0.108 |
| J44 · Any weekly group activity<br>No / unselected vs Yes / selected | · | ● | 0.45 | 0.47 | 1.54 | 1.41 | +0.042 | -0.087 |
| J44 · Number in household<br>Yes / selected vs No / unselected | · | ● | 0.46 | 0.48 | 1.53 | 1.41 | +0.044 | -0.080 |
| J44 · Townsend deprivation index at recruitment<br>P90 vs P10 | · | ● | 0.44 | 0.48 | 1.59 | 1.45 | +0.090 | -0.096 |
| J44 · No listed qualifications<br>Yes / selected vs No / unselected | ● | ● | 0.43 | 0.51 | 1.57 | 1.41 | +0.167 | -0.103 |
| J44 · Employment: In paid employment or self-employed<br>No / unselected vs Yes / selected | · | ● | 0.46 | 0.47 | 1.57 | 1.45 | +0.019 | -0.075 |
| J44 · Employment: Unable to work because of sickness or…<br>Yes / selected vs No / unselected | ● | ● | 0.47 | 0.62 | 1.51 | 1.26 | +0.280 | -0.183 |
| J44 · Attendance/disability/mobility allowance: Attendance…<br>Yes / selected vs No / unselected | · | ● | 0.46 | 0.58 | 1.50 | 1.19 | +0.237 | -0.231 |
| J44 · Attendance/disability/mobility allowance: Disability…<br>Yes / selected vs No / unselected | ● | ● | 0.47 | 0.61 | 1.53 | 1.21 | +0.264 | -0.238 |



**Supplementary Fig. S22. Disease associations across behavioural context (continued, page 10 of 17).**
Rows show additional behavioural contrasts. The first four columns give hazard ratios at reference and compared levels; the last two give differences in log(HR). Dots in S/H identify Bonferroni-significant parent interactions; × denotes an unavailable estimate.

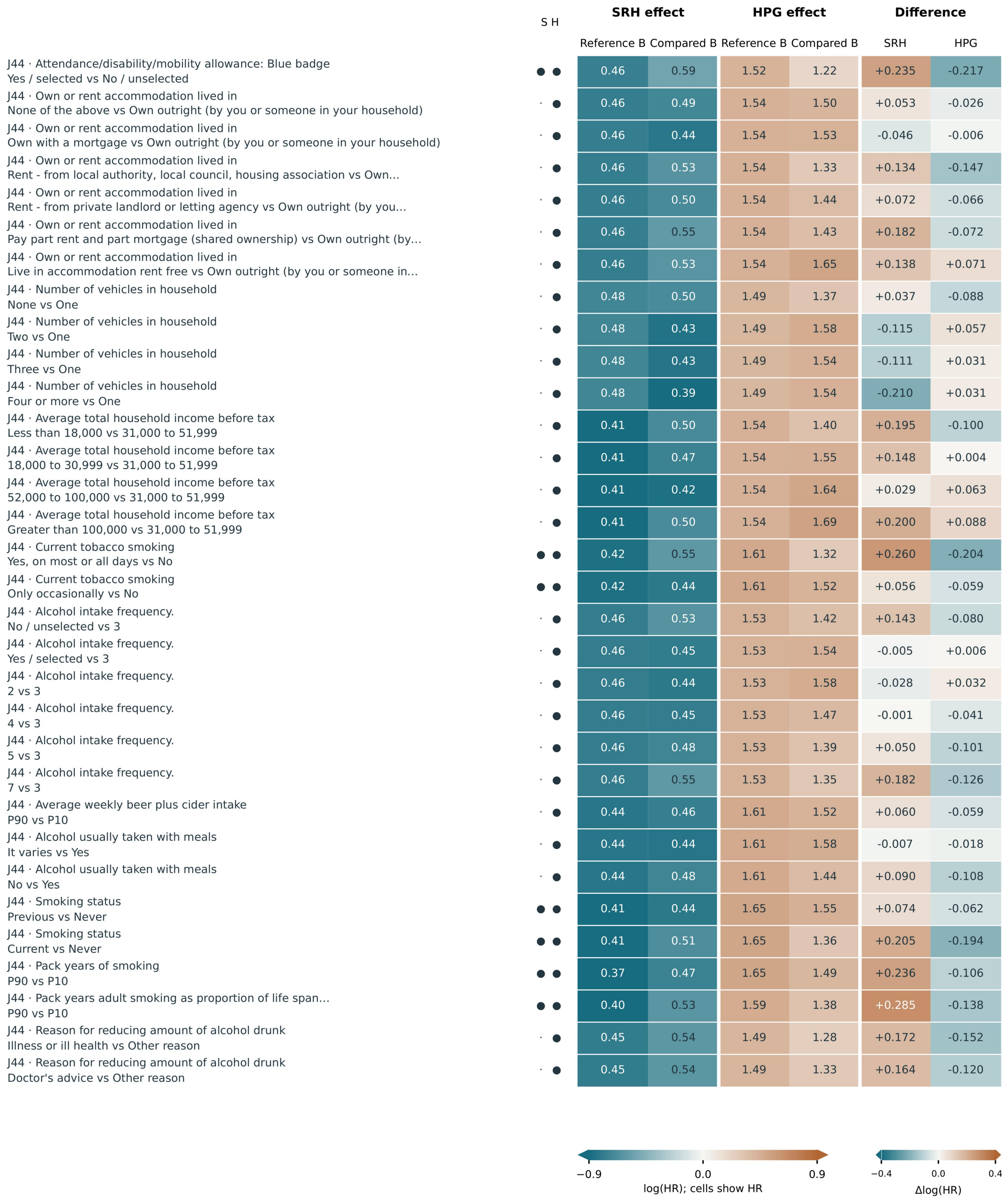

| | S | H | SRH effect | | HPG effect | | Difference | |
|---|---|---|---|---|---|---|---|---|
| | | | Reference B | Compared B | Reference B | Compared B | SRH | HPG |
| J44 · Attendance/disability/mobility allowance: Blue badge<br>Yes / selected vs No / unselected | ● | ● | 0.46 | 0.59 | 1.52 | 1.22 | +0.235 | -0.217 |
| J44 · Own or rent accommodation lived in<br>None of the above vs Own outright (by you or someone in your household) | · | ● | 0.46 | 0.49 | 1.54 | 1.50 | +0.053 | -0.026 |
| J44 · Own or rent accommodation lived in<br>Own with a mortgage vs Own outright (by you or someone in your household) | · | ● | 0.46 | 0.44 | 1.54 | 1.53 | -0.046 | -0.006 |
| J44 · Own or rent accommodation lived in<br>Rent - from local authority, local council, housing association vs Own… | · | ● | 0.46 | 0.53 | 1.54 | 1.33 | +0.134 | -0.147 |
| J44 · Own or rent accommodation lived in<br>Rent - from private landlord or letting agency vs Own outright (by you… | · | ● | 0.46 | 0.50 | 1.54 | 1.44 | +0.072 | -0.066 |
| J44 · Own or rent accommodation lived in<br>Pay part rent and part mortgage (shared ownership) vs Own outright (by… | · | ● | 0.46 | 0.55 | 1.54 | 1.43 | +0.182 | -0.072 |
| J44 · Own or rent accommodation lived in<br>Live in accommodation rent free vs Own outright (by you or someone in… | · | ● | 0.46 | 0.53 | 1.54 | 1.65 | +0.138 | +0.071 |
| J44 · Number of vehicles in household<br>None vs One | · | ● | 0.48 | 0.50 | 1.49 | 1.37 | +0.037 | -0.088 |
| J44 · Number of vehicles in household<br>Two vs One | · | ● | 0.48 | 0.43 | 1.49 | 1.58 | -0.115 | +0.057 |
| J44 · Number of vehicles in household<br>Three vs One | · | ● | 0.48 | 0.43 | 1.49 | 1.54 | -0.111 | +0.031 |
| J44 · Number of vehicles in household<br>Four or more vs One | · | ● | 0.48 | 0.39 | 1.49 | 1.54 | -0.210 | +0.031 |
| J44 · Average total household income before tax<br>Less than 18,000 vs 31,000 to 51,999 | · | ● | 0.41 | 0.50 | 1.54 | 1.40 | +0.195 | -0.100 |
| J44 · Average total household income before tax<br>18,000 to 30,999 vs 31,000 to 51,999 | · | ● | 0.41 | 0.47 | 1.54 | 1.55 | +0.148 | +0.004 |
| J44 · Average total household income before tax<br>52,000 to 100,000 vs 31,000 to 51,999 | · | ● | 0.41 | 0.42 | 1.54 | 1.64 | +0.029 | +0.063 |
| J44 · Average total household income before tax<br>Greater than 100,000 vs 31,000 to 51,999 | · | ● | 0.41 | 0.50 | 1.54 | 1.69 | +0.200 | +0.088 |
| J44 · Current tobacco smoking<br>Yes, on most or all days vs No | ● | ● | 0.42 | 0.55 | 1.61 | 1.32 | +0.260 | -0.204 |
| J44 · Current tobacco smoking<br>Only occasionally vs No | ● | ● | 0.42 | 0.44 | 1.61 | 1.52 | +0.056 | -0.059 |
| J44 · Alcohol intake frequency.<br>No / unselected vs 3 | · | ● | 0.46 | 0.53 | 1.53 | 1.42 | +0.143 | -0.080 |
| J44 · Alcohol intake frequency.<br>Yes / selected vs 3 | · | ● | 0.46 | 0.45 | 1.53 | 1.54 | -0.005 | +0.006 |
| J44 · Alcohol intake frequency.<br>2 vs 3 | · | ● | 0.46 | 0.44 | 1.53 | 1.58 | -0.028 | +0.032 |
| J44 · Alcohol intake frequency.<br>4 vs 3 | · | ● | 0.46 | 0.45 | 1.53 | 1.47 | -0.001 | -0.041 |
| J44 · Alcohol intake frequency.<br>5 vs 3 | · | ● | 0.46 | 0.48 | 1.53 | 1.39 | +0.050 | -0.101 |
| J44 · Alcohol intake frequency.<br>7 vs 3 | · | ● | 0.46 | 0.55 | 1.53 | 1.35 | +0.182 | -0.126 |
| J44 · Average weekly beer plus cider intake<br>P90 vs P10 | · | ● | 0.44 | 0.46 | 1.61 | 1.52 | +0.060 | -0.059 |
| J44 · Alcohol usually taken with meals<br>It varies vs Yes | · | ● | 0.44 | 0.44 | 1.61 | 1.58 | -0.007 | -0.018 |
| J44 · Alcohol usually taken with meals<br>No vs Yes | · | ● | 0.44 | 0.48 | 1.61 | 1.44 | +0.090 | -0.108 |
| J44 · Smoking status<br>Previous vs Never | ● | ● | 0.41 | 0.44 | 1.65 | 1.55 | +0.074 | -0.062 |
| J44 · Smoking status<br>Current vs Never | ● | ● | 0.41 | 0.51 | 1.65 | 1.36 | +0.205 | -0.194 |
| J44 · Pack years of smoking<br>P90 vs P10 | ● | ● | 0.37 | 0.47 | 1.65 | 1.49 | +0.236 | -0.106 |
| J44 · Pack years adult smoking as proportion of life span…<br>P90 vs P10 | ● | ● | 0.40 | 0.53 | 1.59 | 1.38 | +0.285 | -0.138 |
| J44 · Reason for reducing amount of alcohol drunk<br>Illness or ill health vs Other reason | · | ● | 0.45 | 0.54 | 1.49 | 1.28 | +0.172 | -0.152 |
| J44 · Reason for reducing amount of alcohol drunk<br>Doctor's advice vs Other reason | · | ● | 0.45 | 0.54 | 1.49 | 1.33 | +0.164 | -0.120 |



**Supplementary Fig. S22. Disease associations across behavioural context (continued, page 11 of 17).**
Rows show additional behavioural contrasts. The first four columns give hazard ratios at reference and compared levels; the last two give differences in log(HR). Dots in S/H identify Bonferroni-significant parent interactions; × denotes an unavailable estimate.

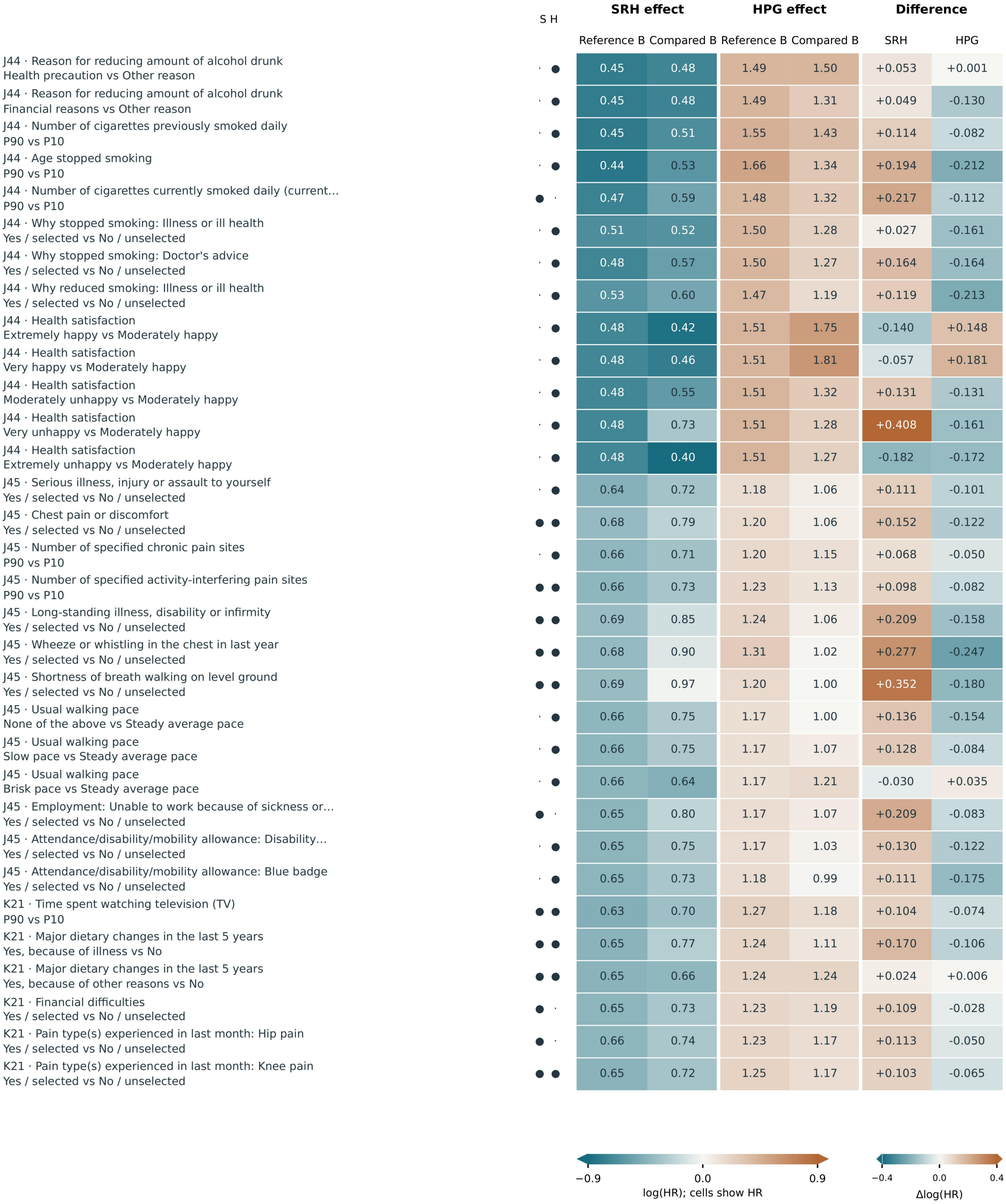

| | S | H | SRH effect | | HPG effect | | Difference | |
|---|---|---|---|---|---|---|---|---|
| | | | Reference B | Compared B | Reference B | Compared B | SRH | HPG |
| J44 · Reason for reducing amount of alcohol drunk<br>Health precaution vs Other reason | · | ● | 0.45 | 0.48 | 1.49 | 1.50 | +0.053 | +0.001 |
| J44 · Reason for reducing amount of alcohol drunk<br>Financial reasons vs Other reason | · | ● | 0.45 | 0.48 | 1.49 | 1.31 | +0.049 | -0.130 |
| J44 · Number of cigarettes previously smoked daily<br>P90 vs P10 | · | ● | 0.45 | 0.51 | 1.55 | 1.43 | +0.114 | -0.082 |
| J44 · Age stopped smoking<br>P90 vs P10 | · | ● | 0.44 | 0.53 | 1.66 | 1.34 | +0.194 | -0.212 |
| J44 · Number of cigarettes currently smoked daily (current…<br>P90 vs P10 | ● | · | 0.47 | 0.59 | 1.48 | 1.32 | +0.217 | -0.112 |
| J44 · Why stopped smoking: Illness or ill health<br>Yes / selected vs No / unselected | · | ● | 0.51 | 0.52 | 1.50 | 1.28 | +0.027 | -0.161 |
| J44 · Why stopped smoking: Doctor's advice<br>Yes / selected vs No / unselected | · | ● | 0.48 | 0.57 | 1.50 | 1.27 | +0.164 | -0.164 |
| J44 · Why reduced smoking: Illness or ill health<br>Yes / selected vs No / unselected | · | ● | 0.53 | 0.60 | 1.47 | 1.19 | +0.119 | -0.213 |
| J44 · Health satisfaction<br>Extremely happy vs Moderately happy | · | ● | 0.48 | 0.42 | 1.51 | 1.75 | -0.140 | +0.148 |
| J44 · Health satisfaction<br>Very happy vs Moderately happy | · | ● | 0.48 | 0.46 | 1.51 | 1.81 | -0.057 | +0.181 |
| J44 · Health satisfaction<br>Moderately unhappy vs Moderately happy | · | ● | 0.48 | 0.55 | 1.51 | 1.32 | +0.131 | -0.131 |
| J44 · Health satisfaction<br>Very unhappy vs Moderately happy | · | ● | 0.48 | 0.73 | 1.51 | 1.28 | +0.408 | -0.161 |
| J44 · Health satisfaction<br>Extremely unhappy vs Moderately happy | · | ● | 0.48 | 0.40 | 1.51 | 1.27 | -0.182 | -0.172 |
| J45 · Serious illness, injury or assault to yourself<br>Yes / selected vs No / unselected | · | ● | 0.64 | 0.72 | 1.18 | 1.06 | +0.111 | -0.101 |
| J45 · Chest pain or discomfort<br>Yes / selected vs No / unselected | ● | ● | 0.68 | 0.79 | 1.20 | 1.06 | +0.152 | -0.122 |
| J45 · Number of specified chronic pain sites<br>P90 vs P10 | · | ● | 0.66 | 0.71 | 1.20 | 1.15 | +0.068 | -0.050 |
| J45 · Number of specified activity-interfering pain sites<br>P90 vs P10 | ● | ● | 0.66 | 0.73 | 1.23 | 1.13 | +0.098 | -0.082 |
| J45 · Long-standing illness, disability or infirmity<br>Yes / selected vs No / unselected | ● | ● | 0.69 | 0.85 | 1.24 | 1.06 | +0.209 | -0.158 |
| J45 · Wheeze or whistling in the chest in last year<br>Yes / selected vs No / unselected | ● | ● | 0.68 | 0.90 | 1.31 | 1.02 | +0.277 | -0.247 |
| J45 · Shortness of breath walking on level ground<br>Yes / selected vs No / unselected | ● | ● | 0.69 | 0.97 | 1.20 | 1.00 | +0.352 | -0.180 |
| J45 · Usual walking pace<br>None of the above vs Steady average pace | · | ● | 0.66 | 0.75 | 1.17 | 1.00 | +0.136 | -0.154 |
| J45 · Usual walking pace<br>Slow pace vs Steady average pace | · | ● | 0.66 | 0.75 | 1.17 | 1.07 | +0.128 | -0.084 |
| J45 · Usual walking pace<br>Brisk pace vs Steady average pace | · | ● | 0.66 | 0.64 | 1.17 | 1.21 | -0.030 | +0.035 |
| J45 · Employment: Unable to work because of sickness or…<br>Yes / selected vs No / unselected | ● | · | 0.65 | 0.80 | 1.17 | 1.07 | +0.209 | -0.083 |
| J45 · Attendance/disability/mobility allowance: Disability…<br>Yes / selected vs No / unselected | · | ● | 0.65 | 0.75 | 1.17 | 1.03 | +0.130 | -0.122 |
| J45 · Attendance/disability/mobility allowance: Blue badge<br>Yes / selected vs No / unselected | · | ● | 0.65 | 0.73 | 1.18 | 0.99 | +0.111 | -0.175 |
| K21 · Time spent watching television (TV)<br>P90 vs P10 | ● | ● | 0.63 | 0.70 | 1.27 | 1.18 | +0.104 | -0.074 |
| K21 · Major dietary changes in the last 5 years<br>Yes, because of illness vs No | ● | ● | 0.65 | 0.77 | 1.24 | 1.11 | +0.170 | -0.106 |
| K21 · Major dietary changes in the last 5 years<br>Yes, because of other reasons vs No | ● | ● | 0.65 | 0.66 | 1.24 | 1.24 | +0.024 | +0.006 |
| K21 · Financial difficulties<br>Yes / selected vs No / unselected | ● | · | 0.65 | 0.73 | 1.23 | 1.19 | +0.109 | -0.028 |
| K21 · Pain type(s) experienced in last month: Hip pain<br>Yes / selected vs No / unselected | ● | · | 0.66 | 0.74 | 1.23 | 1.17 | +0.113 | -0.050 |
| K21 · Pain type(s) experienced in last month: Knee pain<br>Yes / selected vs No / unselected | ● | ● | 0.65 | 0.72 | 1.25 | 1.17 | +0.103 | -0.065 |



**Supplementary Fig. S22. Disease associations across behavioural context (continued, page 12 of 17).**
Rows show additional behavioural contrasts. The first four columns give hazard ratios at reference and compared levels; the last two give differences in log(HR). Dots in S/H identify Bonferroni-significant parent interactions; × denotes an unavailable estimate.

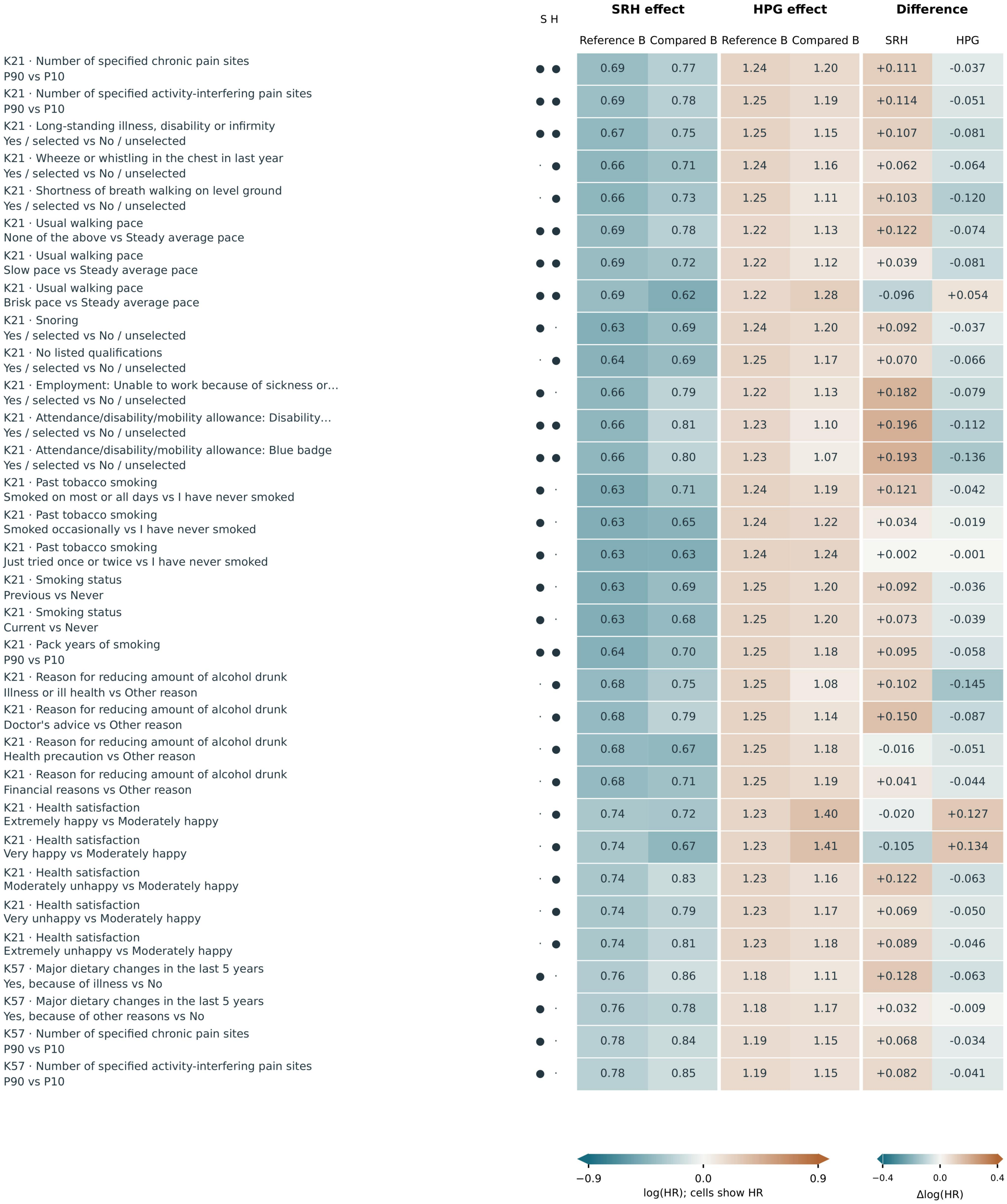

| | S | H | SRH effect | | HPG effect | | Difference | |
|---|---|---|---|---|---|---|---|---|
| | | | Reference B | Compared B | Reference B | Compared B | SRH | HPG |
| K21 · Number of specified chronic pain sites<br>P90 vs P10 | ● | ● | 0.69 | 0.77 | 1.24 | 1.20 | +0.111 | -0.037 |
| K21 · Number of specified activity-interfering pain sites<br>P90 vs P10 | ● | ● | 0.69 | 0.78 | 1.25 | 1.19 | +0.114 | -0.051 |
| K21 · Long-standing illness, disability or infirmity<br>Yes / selected vs No / unselected | ● | ● | 0.67 | 0.75 | 1.25 | 1.15 | +0.107 | -0.081 |
| K21 · Wheeze or whistling in the chest in last year<br>Yes / selected vs No / unselected | · | ● | 0.66 | 0.71 | 1.24 | 1.16 | +0.062 | -0.064 |
| K21 · Shortness of breath walking on level ground<br>Yes / selected vs No / unselected | · | ● | 0.66 | 0.73 | 1.25 | 1.11 | +0.103 | -0.120 |
| K21 · Usual walking pace<br>None of the above vs Steady average pace | ● | ● | 0.69 | 0.78 | 1.22 | 1.13 | +0.122 | -0.074 |
| K21 · Usual walking pace<br>Slow pace vs Steady average pace | ● | ● | 0.69 | 0.72 | 1.22 | 1.12 | +0.039 | -0.081 |
| K21 · Usual walking pace<br>Brisk pace vs Steady average pace | ● | ● | 0.69 | 0.62 | 1.22 | 1.28 | -0.096 | +0.054 |
| K21 · Snoring<br>Yes / selected vs No / unselected | ● | · | 0.63 | 0.69 | 1.24 | 1.20 | +0.092 | -0.037 |
| K21 · No listed qualifications<br>Yes / selected vs No / unselected | · | ● | 0.64 | 0.69 | 1.25 | 1.17 | +0.070 | -0.066 |
| K21 · Employment: Unable to work because of sickness or…<br>Yes / selected vs No / unselected | ● | · | 0.66 | 0.79 | 1.22 | 1.13 | +0.182 | -0.079 |
| K21 · Attendance/disability/mobility allowance: Disability…<br>Yes / selected vs No / unselected | ● | ● | 0.66 | 0.81 | 1.23 | 1.10 | +0.196 | -0.112 |
| K21 · Attendance/disability/mobility allowance: Blue badge<br>Yes / selected vs No / unselected | ● | ● | 0.66 | 0.80 | 1.23 | 1.07 | +0.193 | -0.136 |
| K21 · Past tobacco smoking<br>Smoked on most or all days vs I have never smoked | ● | · | 0.63 | 0.71 | 1.24 | 1.19 | +0.121 | -0.042 |
| K21 · Past tobacco smoking<br>Smoked occasionally vs I have never smoked | ● | · | 0.63 | 0.65 | 1.24 | 1.22 | +0.034 | -0.019 |
| K21 · Past tobacco smoking<br>Just tried once or twice vs I have never smoked | ● | · | 0.63 | 0.63 | 1.24 | 1.24 | +0.002 | -0.001 |
| K21 · Smoking status<br>Previous vs Never | ● | · | 0.63 | 0.69 | 1.25 | 1.20 | +0.092 | -0.036 |
| K21 · Smoking status<br>Current vs Never | ● | · | 0.63 | 0.68 | 1.25 | 1.20 | +0.073 | -0.039 |
| K21 · Pack years of smoking<br>P90 vs P10 | ● | ● | 0.64 | 0.70 | 1.25 | 1.18 | +0.095 | -0.058 |
| K21 · Reason for reducing amount of alcohol drunk<br>Illness or ill health vs Other reason | · | ● | 0.68 | 0.75 | 1.25 | 1.08 | +0.102 | -0.145 |
| K21 · Reason for reducing amount of alcohol drunk<br>Doctor's advice vs Other reason | · | ● | 0.68 | 0.79 | 1.25 | 1.14 | +0.150 | -0.087 |
| K21 · Reason for reducing amount of alcohol drunk<br>Health precaution vs Other reason | · | ● | 0.68 | 0.67 | 1.25 | 1.18 | -0.016 | -0.051 |
| K21 · Reason for reducing amount of alcohol drunk<br>Financial reasons vs Other reason | · | ● | 0.68 | 0.71 | 1.25 | 1.19 | +0.041 | -0.044 |
| K21 · Health satisfaction<br>Extremely happy vs Moderately happy | · | ● | 0.74 | 0.72 | 1.23 | 1.40 | -0.020 | +0.127 |
| K21 · Health satisfaction<br>Very happy vs Moderately happy | · | ● | 0.74 | 0.67 | 1.23 | 1.41 | -0.105 | +0.134 |
| K21 · Health satisfaction<br>Moderately unhappy vs Moderately happy | · | ● | 0.74 | 0.83 | 1.23 | 1.16 | +0.122 | -0.063 |
| K21 · Health satisfaction<br>Very unhappy vs Moderately happy | · | ● | 0.74 | 0.79 | 1.23 | 1.17 | +0.069 | -0.050 |
| K21 · Health satisfaction<br>Extremely unhappy vs Moderately happy | · | ● | 0.74 | 0.81 | 1.23 | 1.18 | +0.089 | -0.046 |
| K57 · Major dietary changes in the last 5 years<br>Yes, because of illness vs No | ● | · | 0.76 | 0.86 | 1.18 | 1.11 | +0.128 | -0.063 |
| K57 · Major dietary changes in the last 5 years<br>Yes, because of other reasons vs No | ● | · | 0.76 | 0.78 | 1.18 | 1.17 | +0.032 | -0.009 |
| K57 · Number of specified chronic pain sites<br>P90 vs P10 | ● | · | 0.78 | 0.84 | 1.19 | 1.15 | +0.068 | -0.034 |
| K57 · Number of specified activity-interfering pain sites<br>P90 vs P10 | ● | · | 0.78 | 0.85 | 1.19 | 1.15 | +0.082 | -0.041 |



**Supplementary Fig. S22. Disease associations across behavioural context (continued, page 13 of 17).**
Rows show additional behavioural contrasts. The first four columns give hazard ratios at reference and compared levels; the last two give differences in log(HR). Dots in S/H identify Bonferroni-significant parent interactions; × denotes an unavailable estimate.

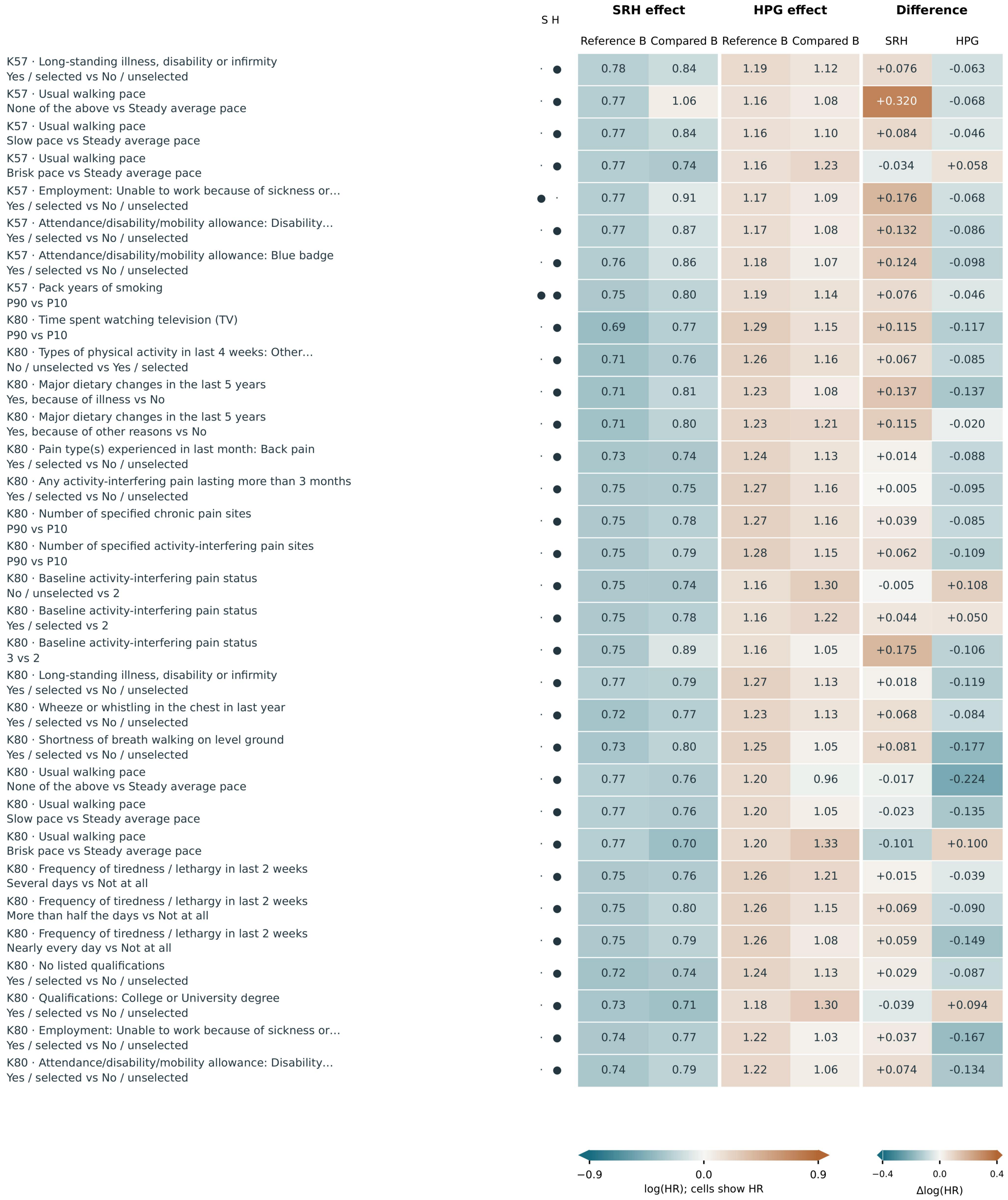

| | S | H | SRH effect | | HPG effect | | Difference | |
|---|---|---|---|---|---|---|---|---|
| | | | Reference B | Compared B | Reference B | Compared B | SRH | HPG |
| K57 · Long-standing illness, disability or infirmity<br>Yes / selected vs No / unselected | · | ● | 0.78 | 0.84 | 1.19 | 1.12 | +0.076 | -0.063 |
| K57 · Usual walking pace<br>None of the above vs Steady average pace | · | ● | 0.77 | 1.06 | 1.16 | 1.08 | +0.320 | -0.068 |
| K57 · Usual walking pace<br>Slow pace vs Steady average pace | · | ● | 0.77 | 0.84 | 1.16 | 1.10 | +0.084 | -0.046 |
| K57 · Usual walking pace<br>Brisk pace vs Steady average pace | · | ● | 0.77 | 0.74 | 1.16 | 1.23 | -0.034 | +0.058 |
| K57 · Employment: Unable to work because of sickness or…<br>Yes / selected vs No / unselected | ● | · | 0.77 | 0.91 | 1.17 | 1.09 | +0.176 | -0.068 |
| K57 · Attendance/disability/mobility allowance: Disability…<br>Yes / selected vs No / unselected | · | ● | 0.77 | 0.87 | 1.17 | 1.08 | +0.132 | -0.086 |
| K57 · Attendance/disability/mobility allowance: Blue badge<br>Yes / selected vs No / unselected | · | ● | 0.76 | 0.86 | 1.18 | 1.07 | +0.124 | -0.098 |
| K57 · Pack years of smoking<br>P90 vs P10 | ● | ● | 0.75 | 0.80 | 1.19 | 1.14 | +0.076 | -0.046 |
| K80 · Time spent watching television (TV)<br>P90 vs P10 | · | ● | 0.69 | 0.77 | 1.29 | 1.15 | +0.115 | -0.117 |
| K80 · Types of physical activity in last 4 weeks: Other…<br>No / unselected vs Yes / selected | · | ● | 0.71 | 0.76 | 1.26 | 1.16 | +0.067 | -0.085 |
| K80 · Major dietary changes in the last 5 years<br>Yes, because of illness vs No | · | ● | 0.71 | 0.81 | 1.23 | 1.08 | +0.137 | -0.137 |
| K80 · Major dietary changes in the last 5 years<br>Yes, because of other reasons vs No | · | ● | 0.71 | 0.80 | 1.23 | 1.21 | +0.115 | -0.020 |
| K80 · Pain type(s) experienced in last month: Back pain<br>Yes / selected vs No / unselected | · | ● | 0.73 | 0.74 | 1.24 | 1.13 | +0.014 | -0.088 |
| K80 · Any activity-interfering pain lasting more than 3 months<br>Yes / selected vs No / unselected | · | ● | 0.75 | 0.75 | 1.27 | 1.16 | +0.005 | -0.095 |
| K80 · Number of specified chronic pain sites<br>P90 vs P10 | · | ● | 0.75 | 0.78 | 1.27 | 1.16 | +0.039 | -0.085 |
| K80 · Number of specified activity-interfering pain sites<br>P90 vs P10 | · | ● | 0.75 | 0.79 | 1.28 | 1.15 | +0.062 | -0.109 |
| K80 · Baseline activity-interfering pain status<br>No / unselected vs 2 | · | ● | 0.75 | 0.74 | 1.16 | 1.30 | -0.005 | +0.108 |
| K80 · Baseline activity-interfering pain status<br>Yes / selected vs 2 | · | ● | 0.75 | 0.78 | 1.16 | 1.22 | +0.044 | +0.050 |
| K80 · Baseline activity-interfering pain status<br>3 vs 2 | · | ● | 0.75 | 0.89 | 1.16 | 1.05 | +0.175 | -0.106 |
| K80 · Long-standing illness, disability or infirmity<br>Yes / selected vs No / unselected | · | ● | 0.77 | 0.79 | 1.27 | 1.13 | +0.018 | -0.119 |
| K80 · Wheeze or whistling in the chest in last year<br>Yes / selected vs No / unselected | · | ● | 0.72 | 0.77 | 1.23 | 1.13 | +0.068 | -0.084 |
| K80 · Shortness of breath walking on level ground<br>Yes / selected vs No / unselected | · | ● | 0.73 | 0.80 | 1.25 | 1.05 | +0.081 | -0.177 |
| K80 · Usual walking pace<br>None of the above vs Steady average pace | · | ● | 0.77 | 0.76 | 1.20 | 0.96 | -0.017 | -0.224 |
| K80 · Usual walking pace<br>Slow pace vs Steady average pace | · | ● | 0.77 | 0.76 | 1.20 | 1.05 | -0.023 | -0.135 |
| K80 · Usual walking pace<br>Brisk pace vs Steady average pace | · | ● | 0.77 | 0.70 | 1.20 | 1.33 | -0.101 | +0.100 |
| K80 · Frequency of tiredness / lethargy in last 2 weeks<br>Several days vs Not at all | · | ● | 0.75 | 0.76 | 1.26 | 1.21 | +0.015 | -0.039 |
| K80 · Frequency of tiredness / lethargy in last 2 weeks<br>More than half the days vs Not at all | · | ● | 0.75 | 0.80 | 1.26 | 1.15 | +0.069 | -0.090 |
| K80 · Frequency of tiredness / lethargy in last 2 weeks<br>Nearly every day vs Not at all | · | ● | 0.75 | 0.79 | 1.26 | 1.08 | +0.059 | -0.149 |
| K80 · No listed qualifications<br>Yes / selected vs No / unselected | · | ● | 0.72 | 0.74 | 1.24 | 1.13 | +0.029 | -0.087 |
| K80 · Qualifications: College or University degree<br>Yes / selected vs No / unselected | · | ● | 0.73 | 0.71 | 1.18 | 1.30 | -0.039 | +0.094 |
| K80 · Employment: Unable to work because of sickness or…<br>Yes / selected vs No / unselected | · | ● | 0.74 | 0.77 | 1.22 | 1.03 | +0.037 | -0.167 |
| K80 · Attendance/disability/mobility allowance: Disability…<br>Yes / selected vs No / unselected | · | ● | 0.74 | 0.79 | 1.22 | 1.06 | +0.074 | -0.134 |



**Supplementary Fig. S22. Disease associations across behavioural context (continued, page 14 of 17).**
Rows show additional behavioural contrasts. The first four columns give hazard ratios at reference and compared levels; the last two give differences in log(HR). Dots in S/H identify Bonferroni-significant parent interactions; × denotes an unavailable estimate.

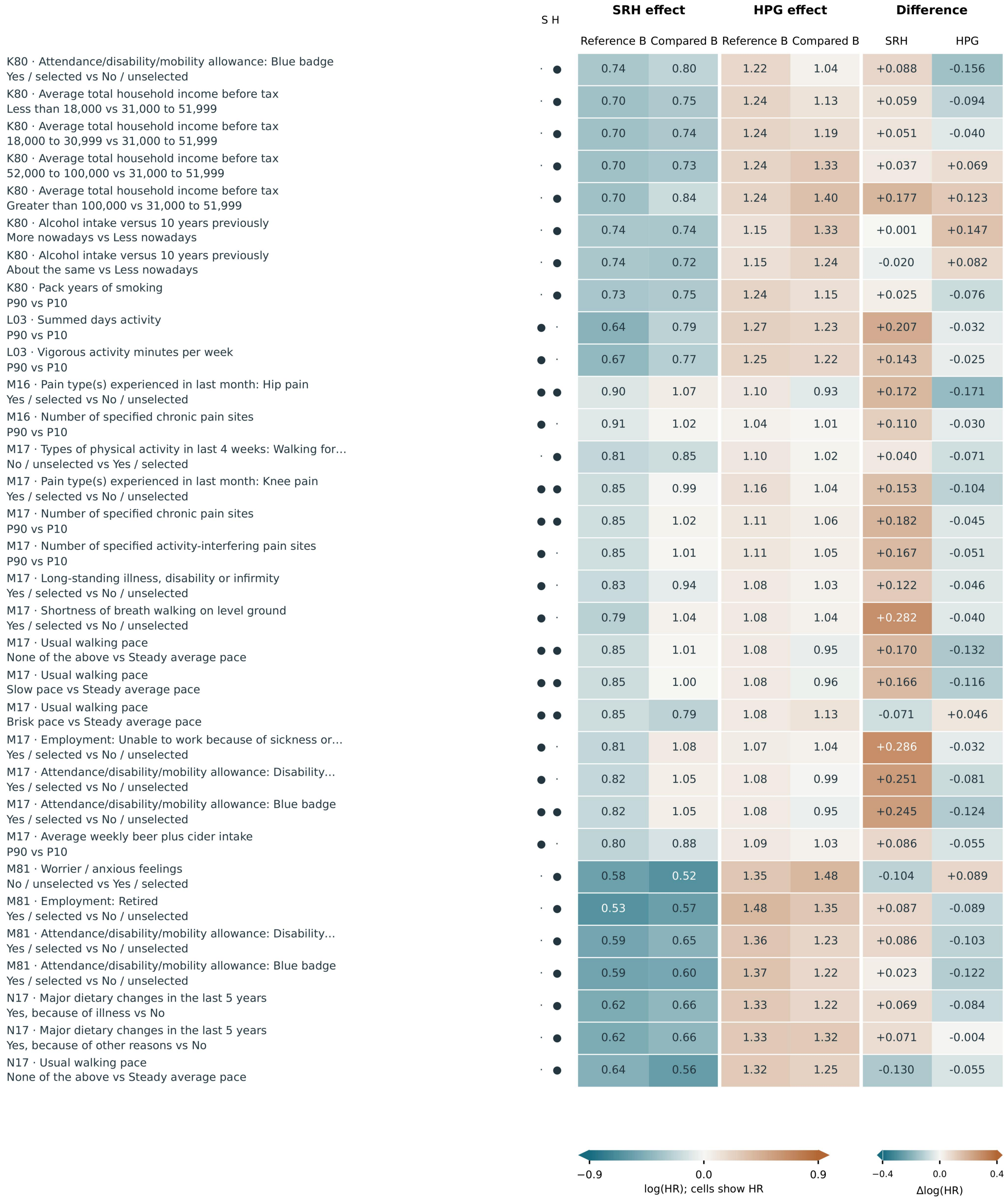

| | S | H | SRH effect | | HPG effect | | Difference | |
|---|---|---|---|---|---|---|---|---|
| | | | Reference B | Compared B | Reference B | Compared B | SRH | HPG |
| K80 · Attendance/disability/mobility allowance: Blue badge<br>Yes / selected vs No / unselected | · | ● | 0.74 | 0.80 | 1.22 | 1.04 | +0.088 | -0.156 |
| K80 · Average total household income before tax<br>Less than 18,000 vs 31,000 to 51,999 | · | ● | 0.70 | 0.75 | 1.24 | 1.13 | +0.059 | -0.094 |
| K80 · Average total household income before tax<br>18,000 to 30,999 vs 31,000 to 51,999 | · | ● | 0.70 | 0.74 | 1.24 | 1.19 | +0.051 | -0.040 |
| K80 · Average total household income before tax<br>52,000 to 100,000 vs 31,000 to 51,999 | · | ● | 0.70 | 0.73 | 1.24 | 1.33 | +0.037 | +0.069 |
| K80 · Average total household income before tax<br>Greater than 100,000 vs 31,000 to 51,999 | · | ● | 0.70 | 0.84 | 1.24 | 1.40 | +0.177 | +0.123 |
| K80 · Alcohol intake versus 10 years previously<br>More nowadays vs Less nowadays | · | ● | 0.74 | 0.74 | 1.15 | 1.33 | +0.001 | +0.147 |
| K80 · Alcohol intake versus 10 years previously<br>About the same vs Less nowadays | · | ● | 0.74 | 0.72 | 1.15 | 1.24 | -0.020 | +0.082 |
| K80 · Pack years of smoking<br>P90 vs P10 | · | ● | 0.73 | 0.75 | 1.24 | 1.15 | +0.025 | -0.076 |
| L03 · Summed days activity<br>P90 vs P10 | ● | · | 0.64 | 0.79 | 1.27 | 1.23 | +0.207 | -0.032 |
| L03 · Vigorous activity minutes per week<br>P90 vs P10 | ● | · | 0.67 | 0.77 | 1.25 | 1.22 | +0.143 | -0.025 |
| M16 · Pain type(s) experienced in last month: Hip pain<br>Yes / selected vs No / unselected | ● | ● | 0.90 | 1.07 | 1.10 | 0.93 | +0.172 | -0.171 |
| M16 · Number of specified chronic pain sites<br>P90 vs P10 | ● | · | 0.91 | 1.02 | 1.04 | 1.01 | +0.110 | -0.030 |
| M17 · Types of physical activity in last 4 weeks: Walking for…<br>No / unselected vs Yes / selected | · | ● | 0.81 | 0.85 | 1.10 | 1.02 | +0.040 | -0.071 |
| M17 · Pain type(s) experienced in last month: Knee pain<br>Yes / selected vs No / unselected | ● | ● | 0.85 | 0.99 | 1.16 | 1.04 | +0.153 | -0.104 |
| M17 · Number of specified chronic pain sites<br>P90 vs P10 | ● | ● | 0.85 | 1.02 | 1.11 | 1.06 | +0.182 | -0.045 |
| M17 · Number of specified activity-interfering pain sites<br>P90 vs P10 | ● | · | 0.85 | 1.01 | 1.11 | 1.05 | +0.167 | -0.051 |
| M17 · Long-standing illness, disability or infirmity<br>Yes / selected vs No / unselected | ● | · | 0.83 | 0.94 | 1.08 | 1.03 | +0.122 | -0.046 |
| M17 · Shortness of breath walking on level ground<br>Yes / selected vs No / unselected | ● | · | 0.79 | 1.04 | 1.08 | 1.04 | +0.282 | -0.040 |
| M17 · Usual walking pace<br>None of the above vs Steady average pace | ● | ● | 0.85 | 1.01 | 1.08 | 0.95 | +0.170 | -0.132 |
| M17 · Usual walking pace<br>Slow pace vs Steady average pace | ● | ● | 0.85 | 1.00 | 1.08 | 0.96 | +0.166 | -0.116 |
| M17 · Usual walking pace<br>Brisk pace vs Steady average pace | ● | ● | 0.85 | 0.79 | 1.08 | 1.13 | -0.071 | +0.046 |
| M17 · Employment: Unable to work because of sickness or…<br>Yes / selected vs No / unselected | ● | · | 0.81 | 1.08 | 1.07 | 1.04 | +0.286 | -0.032 |
| M17 · Attendance/disability/mobility allowance: Disability…<br>Yes / selected vs No / unselected | ● | · | 0.82 | 1.05 | 1.08 | 0.99 | +0.251 | -0.081 |
| M17 · Attendance/disability/mobility allowance: Blue badge<br>Yes / selected vs No / unselected | ● | ● | 0.82 | 1.05 | 1.08 | 0.95 | +0.245 | -0.124 |
| M17 · Average weekly beer plus cider intake<br>P90 vs P10 | ● | · | 0.80 | 0.88 | 1.09 | 1.03 | +0.086 | -0.055 |
| M81 · Worrier / anxious feelings<br>No / unselected vs Yes / selected | · | ● | 0.58 | 0.52 | 1.35 | 1.48 | -0.104 | +0.089 |
| M81 · Employment: Retired<br>Yes / selected vs No / unselected | · | ● | 0.53 | 0.57 | 1.48 | 1.35 | +0.087 | -0.089 |
| M81 · Attendance/disability/mobility allowance: Disability…<br>Yes / selected vs No / unselected | · | ● | 0.59 | 0.65 | 1.36 | 1.23 | +0.086 | -0.103 |
| M81 · Attendance/disability/mobility allowance: Blue badge<br>Yes / selected vs No / unselected | · | ● | 0.59 | 0.60 | 1.37 | 1.22 | +0.023 | -0.122 |
| N17 · Major dietary changes in the last 5 years<br>Yes, because of illness vs No | · | ● | 0.62 | 0.66 | 1.33 | 1.22 | +0.069 | -0.084 |
| N17 · Major dietary changes in the last 5 years<br>Yes, because of other reasons vs No | · | ● | 0.62 | 0.66 | 1.33 | 1.32 | +0.071 | -0.004 |
| N17 · Usual walking pace<br>None of the above vs Steady average pace | · | ● | 0.64 | 0.56 | 1.32 | 1.25 | -0.130 | -0.055 |



**Supplementary Fig. S22. Disease associations across behavioural context (continued, page 15 of 17).**
Rows show additional behavioural contrasts. The first four columns give hazard ratios at reference and compared levels; the last two give differences in log(HR). Dots in S/H identify Bonferroni-significant parent interactions; × denotes an unavailable estimate.

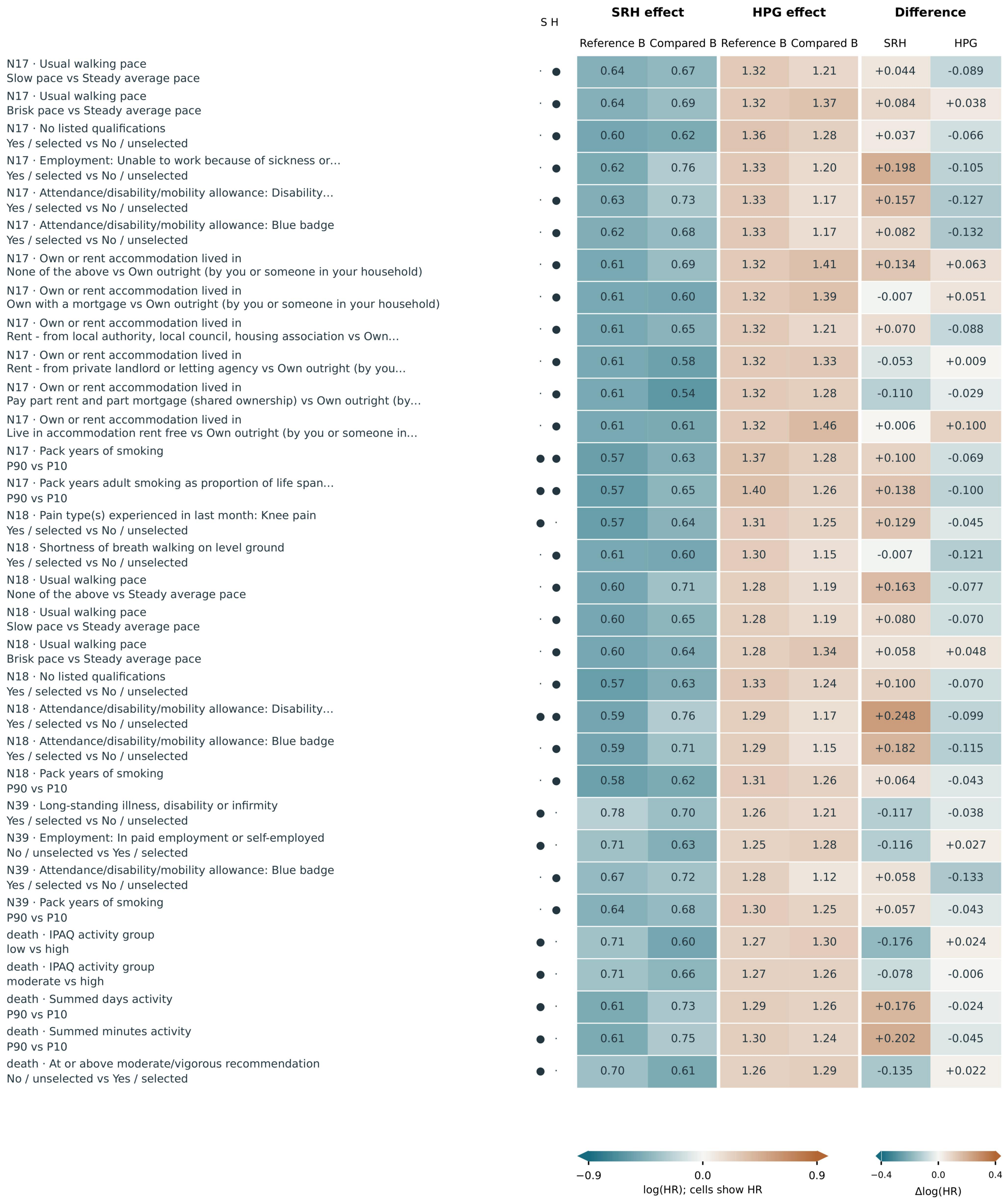


| | S | H | SRH effect | | HPG effect | | Difference | |
|---|---|---|---|---|---|---|---|---|
| | | | Reference B | Compared B | Reference B | Compared B | SRH | HPG |
| N17 · Usual walking pace<br>Slow pace vs Steady average pace | · | ● | 0.64 | 0.67 | 1.32 | 1.21 | +0.044 | -0.089 |
| N17 · Usual walking pace<br>Brisk pace vs Steady average pace | · | ● | 0.64 | 0.69 | 1.32 | 1.37 | +0.084 | +0.038 |
| N17 · No listed qualifications<br>Yes / selected vs No / unselected | · | ● | 0.60 | 0.62 | 1.36 | 1.28 | +0.037 | -0.066 |
| N17 · Employment: Unable to work because of sickness or…<br>Yes / selected vs No / unselected | · | ● | 0.62 | 0.76 | 1.33 | 1.20 | +0.198 | -0.105 |
| N17 · Attendance/disability/mobility allowance: Disability…<br>Yes / selected vs No / unselected | · | ● | 0.63 | 0.73 | 1.33 | 1.17 | +0.157 | -0.127 |
| N17 · Attendance/disability/mobility allowance: Blue badge<br>Yes / selected vs No / unselected | · | ● | 0.62 | 0.68 | 1.33 | 1.17 | +0.082 | -0.132 |
| N17 · Own or rent accommodation lived in<br>None of the above vs Own outright (by you or someone in your household) | · | ● | 0.61 | 0.69 | 1.32 | 1.41 | +0.134 | +0.063 |
| N17 · Own or rent accommodation lived in<br>Own with a mortgage vs Own outright (by you or someone in your household) | · | ● | 0.61 | 0.60 | 1.32 | 1.39 | -0.007 | +0.051 |
| N17 · Own or rent accommodation lived in<br>Rent - from local authority, local council, housing association vs Own… | · | ● | 0.61 | 0.65 | 1.32 | 1.21 | +0.070 | -0.088 |
| N17 · Own or rent accommodation lived in<br>Rent - from private landlord or letting agency vs Own outright (by you… | · | ● | 0.61 | 0.58 | 1.32 | 1.33 | -0.053 | +0.009 |
| N17 · Own or rent accommodation lived in<br>Pay part rent and part mortgage (shared ownership) vs Own outright (by… | · | ● | 0.61 | 0.54 | 1.32 | 1.28 | -0.110 | -0.029 |
| N17 · Own or rent accommodation lived in<br>Live in accommodation rent free vs Own outright (by you or someone in… | · | ● | 0.61 | 0.61 | 1.32 | 1.46 | +0.006 | +0.100 |
| N17 · Pack years of smoking<br>P90 vs P10 | ● | ● | 0.57 | 0.63 | 1.37 | 1.28 | +0.100 | -0.069 |
| N17 · Pack years adult smoking as proportion of life span…<br>P90 vs P10 | ● | ● | 0.57 | 0.65 | 1.40 | 1.26 | +0.138 | -0.100 |
| N18 · Pain type(s) experienced in last month: Knee pain<br>Yes / selected vs No / unselected | ● | · | 0.57 | 0.64 | 1.31 | 1.25 | +0.129 | -0.045 |
| N18 · Shortness of breath walking on level ground<br>Yes / selected vs No / unselected | · | ● | 0.61 | 0.60 | 1.30 | 1.15 | -0.007 | -0.121 |
| N18 · Usual walking pace<br>None of the above vs Steady average pace | · | ● | 0.60 | 0.71 | 1.28 | 1.19 | +0.163 | -0.077 |
| N18 · Usual walking pace<br>Slow pace vs Steady average pace | · | ● | 0.60 | 0.65 | 1.28 | 1.19 | +0.080 | -0.070 |
| N18 · Usual walking pace<br>Brisk pace vs Steady average pace | · | ● | 0.60 | 0.64 | 1.28 | 1.34 | +0.058 | +0.048 |
| N18 · No listed qualifications<br>Yes / selected vs No / unselected | · | ● | 0.57 | 0.63 | 1.33 | 1.24 | +0.100 | -0.070 |
| N18 · Attendance/disability/mobility allowance: Disability…<br>Yes / selected vs No / unselected | ● | ● | 0.59 | 0.76 | 1.29 | 1.17 | +0.248 | -0.099 |
| N18 · Attendance/disability/mobility allowance: Blue badge<br>Yes / selected vs No / unselected | · | ● | 0.59 | 0.71 | 1.29 | 1.15 | +0.182 | -0.115 |
| N18 · Pack years of smoking<br>P90 vs P10 | · | ● | 0.58 | 0.62 | 1.31 | 1.26 | +0.064 | -0.043 |
| N39 · Long-standing illness, disability or infirmity<br>Yes / selected vs No / unselected | ● | · | 0.78 | 0.70 | 1.26 | 1.21 | -0.117 | -0.038 |
| N39 · Employment: In paid employment or self-employed<br>No / unselected vs Yes / selected | ● | · | 0.71 | 0.63 | 1.25 | 1.28 | -0.116 | +0.027 |
| N39 · Attendance/disability/mobility allowance: Blue badge<br>Yes / selected vs No / unselected | · | ● | 0.67 | 0.72 | 1.28 | 1.12 | +0.058 | -0.133 |
| N39 · Pack years of smoking<br>P90 vs P10 | · | ● | 0.64 | 0.68 | 1.30 | 1.25 | +0.057 | -0.043 |
| death · IPAQ activity group<br>low vs high | ● | · | 0.71 | 0.60 | 1.27 | 1.30 | -0.176 | +0.024 |
| death · IPAQ activity group<br>moderate vs high | ● | · | 0.71 | 0.66 | 1.27 | 1.26 | -0.078 | -0.006 |
| death · Summed days activity<br>P90 vs P10 | ● | · | 0.61 | 0.73 | 1.29 | 1.26 | +0.176 | -0.024 |
| death · Summed minutes activity<br>P90 vs P10 | ● | · | 0.61 | 0.75 | 1.30 | 1.24 | +0.202 | -0.045 |
| death · At or above moderate/vigorous recommendation<br>No / unselected vs Yes / selected | ● | · | 0.70 | 0.61 | 1.26 | 1.29 | -0.135 | +0.022 |

**Supplementary Fig. S22. Disease associations across behavioural context (continued, page 16 of 17).**
Rows show additional behavioural contrasts. The first four columns give hazard ratios at reference and compared levels; the last two give differences in log(HR). Dots in S/H identify Bonferroni-significant parent interactions; × denotes an unavailable estimate.

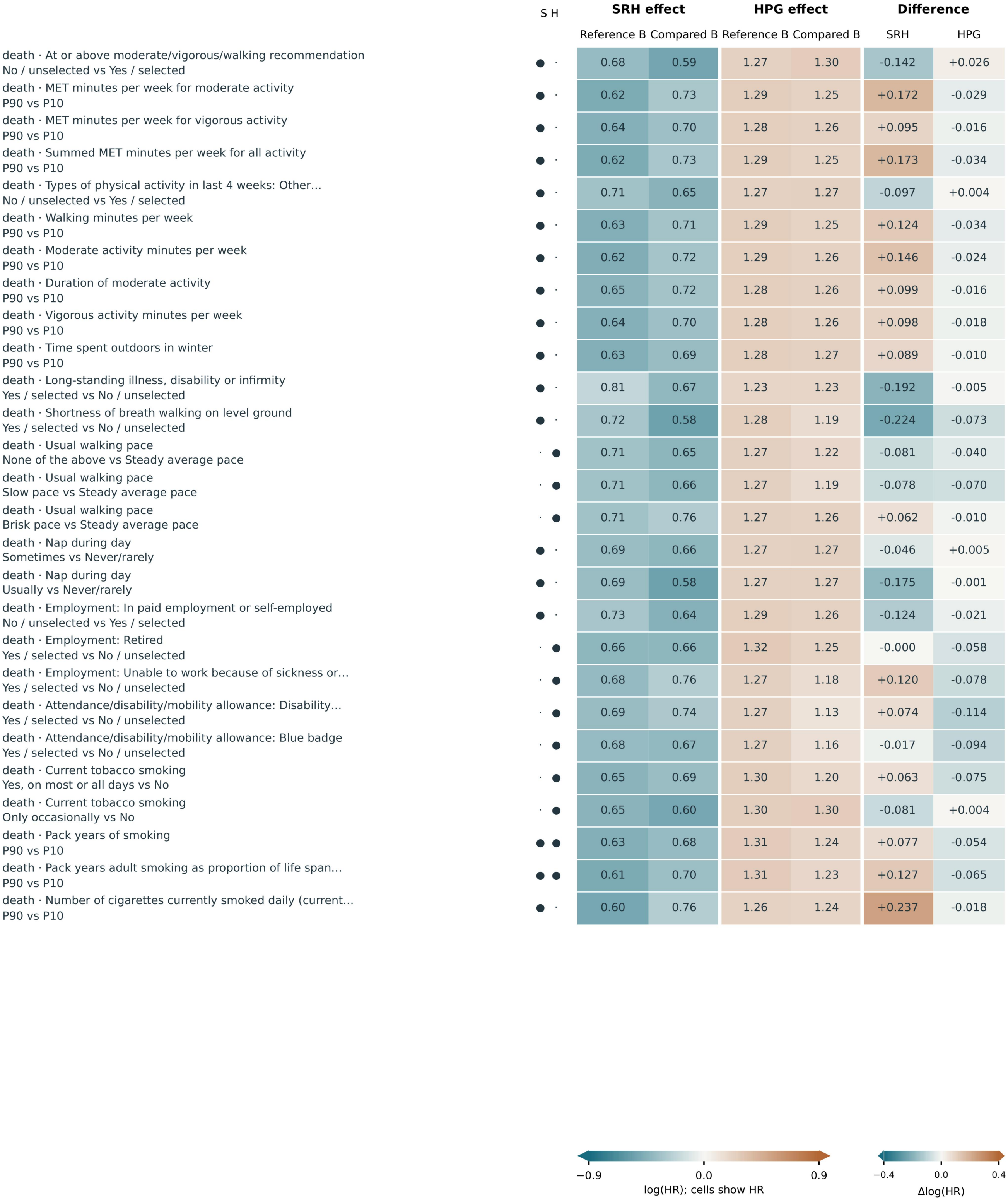

| | S | H | SRH effect | | HPG effect | | Difference | |
|---|---|---|---|---|---|---|---|---|
| | | | Reference B | Compared B | Reference B | Compared B | SRH | HPG |
| death · At or above moderate/vigorous/walking recommendation<br>No / unselected vs Yes / selected | ● | · | 0.68 | 0.59 | 1.27 | 1.30 | -0.142 | +0.026 |
| death · MET minutes per week for moderate activity<br>P90 vs P10 | ● | · | 0.62 | 0.73 | 1.29 | 1.25 | +0.172 | -0.029 |
| death · MET minutes per week for vigorous activity<br>P90 vs P10 | ● | · | 0.64 | 0.70 | 1.28 | 1.26 | +0.095 | -0.016 |
| death · Summed MET minutes per week for all activity<br>P90 vs P10 | ● | · | 0.62 | 0.73 | 1.29 | 1.25 | +0.173 | -0.034 |
| death · Types of physical activity in last 4 weeks: Other…<br>No / unselected vs Yes / selected | ● | · | 0.71 | 0.65 | 1.27 | 1.27 | -0.097 | +0.004 |
| death · Walking minutes per week<br>P90 vs P10 | ● | · | 0.63 | 0.71 | 1.29 | 1.25 | +0.124 | -0.034 |
| death · Moderate activity minutes per week<br>P90 vs P10 | ● | · | 0.62 | 0.72 | 1.29 | 1.26 | +0.146 | -0.024 |
| death · Duration of moderate activity<br>P90 vs P10 | ● | · | 0.65 | 0.72 | 1.28 | 1.26 | +0.099 | -0.016 |
| death · Vigorous activity minutes per week<br>P90 vs P10 | ● | · | 0.64 | 0.70 | 1.28 | 1.26 | +0.098 | -0.018 |
| death · Time spent outdoors in winter<br>P90 vs P10 | ● | · | 0.63 | 0.69 | 1.28 | 1.27 | +0.089 | -0.010 |
| death · Long-standing illness, disability or infirmity<br>Yes / selected vs No / unselected | ● | · | 0.81 | 0.67 | 1.23 | 1.23 | -0.192 | -0.005 |
| death · Shortness of breath walking on level ground<br>Yes / selected vs No / unselected | ● | · | 0.72 | 0.58 | 1.28 | 1.19 | -0.224 | -0.073 |
| death · Usual walking pace<br>None of the above vs Steady average pace | · | ● | 0.71 | 0.65 | 1.27 | 1.22 | -0.081 | -0.040 |
| death · Usual walking pace<br>Slow pace vs Steady average pace | · | ● | 0.71 | 0.66 | 1.27 | 1.19 | -0.078 | -0.070 |
| death · Usual walking pace<br>Brisk pace vs Steady average pace | · | ● | 0.71 | 0.76 | 1.27 | 1.26 | +0.062 | -0.010 |
| death · Nap during day<br>Sometimes vs Never/rarely | ● | · | 0.69 | 0.66 | 1.27 | 1.27 | -0.046 | +0.005 |
| death · Nap during day<br>Usually vs Never/rarely | ● | · | 0.69 | 0.58 | 1.27 | 1.27 | -0.175 | -0.001 |
| death · Employment: In paid employment or self-employed<br>No / unselected vs Yes / selected | ● | · | 0.73 | 0.64 | 1.29 | 1.26 | -0.124 | -0.021 |
| death · Employment: Retired<br>Yes / selected vs No / unselected | · | ● | 0.66 | 0.66 | 1.32 | 1.25 | -0.000 | -0.058 |
| death · Employment: Unable to work because of sickness or…<br>Yes / selected vs No / unselected | · | ● | 0.68 | 0.76 | 1.27 | 1.18 | +0.120 | -0.078 |
| death · Attendance/disability/mobility allowance: Disability…<br>Yes / selected vs No / unselected | · | ● | 0.69 | 0.74 | 1.27 | 1.13 | +0.074 | -0.114 |
| death · Attendance/disability/mobility allowance: Blue badge<br>Yes / selected vs No / unselected | · | ● | 0.68 | 0.67 | 1.27 | 1.16 | -0.017 | -0.094 |
| death · Current tobacco smoking<br>Yes, on most or all days vs No | · | ● | 0.65 | 0.69 | 1.30 | 1.20 | +0.063 | -0.075 |
| death · Current tobacco smoking<br>Only occasionally vs No | · | ● | 0.65 | 0.60 | 1.30 | 1.30 | -0.081 | +0.004 |
| death · Pack years of smoking<br>P90 vs P10 | ● | ● | 0.63 | 0.68 | 1.31 | 1.24 | +0.077 | -0.054 |
| death · Pack years adult smoking as proportion of life span…<br>P90 vs P10 | ● | ● | 0.61 | 0.70 | 1.31 | 1.23 | +0.127 | -0.065 |
| death · Number of cigarettes currently smoked daily (current…<br>P90 vs P10 | ● | · | 0.60 | 0.76 | 1.26 | 1.24 | +0.237 | -0.018 |



**Supplementary Fig. S22. Disease associations across behavioural context (continued, page 17 of 17).**
Rows show additional behavioural contrasts. The first four columns give hazard ratios at reference and compared levels; the last two give differences in log(HR). Dots in S/H identify Bonferroni-significant parent interactions; × denotes an unavailable estimate.

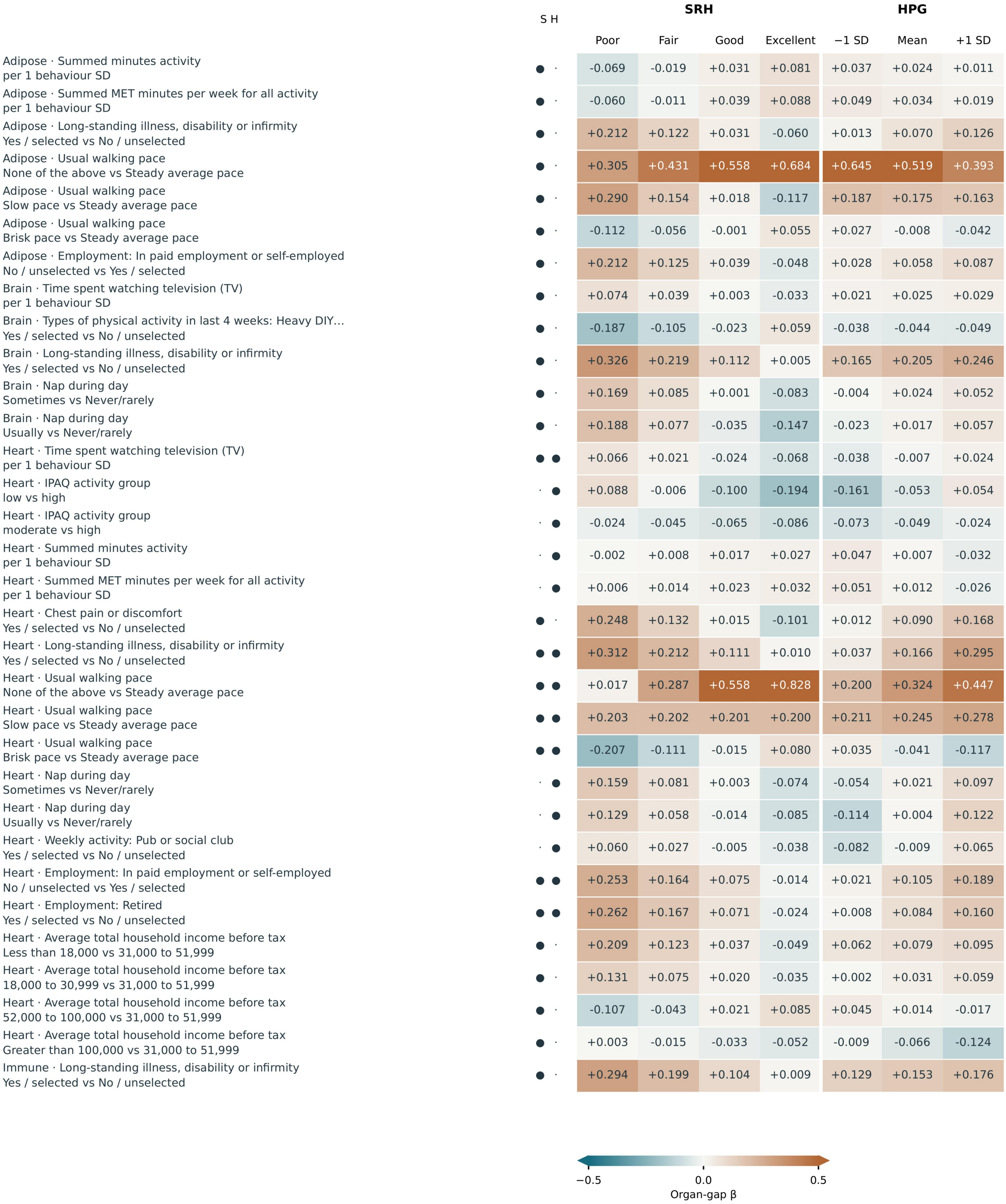

| | | | SRH | | | | HPG | | |
|---|---|---|---|---|---|---|---|---|---|
| | S | H | Poor | Fair | Good | Excellent | −1 SD | Mean | +1 SD |
| Adipose · Summed minutes activity<br>per 1 behaviour SD | ● | · | -0.069 | -0.019 | +0.031 | +0.081 | +0.037 | +0.024 | +0.011 |
| Adipose · Summed MET minutes per week for all activity<br>per 1 behaviour SD | ● | · | -0.060 | -0.011 | +0.039 | +0.088 | +0.049 | +0.034 | +0.019 |
| Adipose · Long-standing illness, disability or infirmity<br>Yes / selected vs No / unselected | ● | · | +0.212 | +0.122 | +0.031 | -0.060 | +0.013 | +0.070 | +0.126 |
| Adipose · Usual walking pace<br>None of the above vs Steady average pace | ● | · | +0.305 | +0.431 | +0.558 | +0.684 | +0.645 | +0.519 | +0.393 |
| Adipose · Usual walking pace<br>Slow pace vs Steady average pace | ● | · | +0.290 | +0.154 | +0.018 | -0.117 | +0.187 | +0.175 | +0.163 |
| Adipose · Usual walking pace<br>Brisk pace vs Steady average pace | ● | · | -0.112 | -0.056 | -0.001 | +0.055 | +0.027 | -0.008 | -0.042 |
| Adipose · Employment: In paid employment or self-employed<br>No / unselected vs Yes / selected | ● | · | +0.212 | +0.125 | +0.039 | -0.048 | +0.028 | +0.058 | +0.087 |
| Brain · Time spent watching television (TV)<br>per 1 behaviour SD | ● | · | +0.074 | +0.039 | +0.003 | -0.033 | +0.021 | +0.025 | +0.029 |
| Brain · Types of physical activity in last 4 weeks: Heavy DIY…<br>Yes / selected vs No / unselected | ● | · | -0.187 | -0.105 | -0.023 | +0.059 | -0.038 | -0.044 | -0.049 |
| Brain · Long-standing illness, disability or infirmity<br>Yes / selected vs No / unselected | ● | · | +0.326 | +0.219 | +0.112 | +0.005 | +0.165 | +0.205 | +0.246 |
| Brain · Nap during day<br>Sometimes vs Never/rarely | ● | · | +0.169 | +0.085 | +0.001 | -0.083 | -0.004 | +0.024 | +0.052 |
| Brain · Nap during day<br>Usually vs Never/rarely | ● | · | +0.188 | +0.077 | -0.035 | -0.147 | -0.023 | +0.017 | +0.057 |
| Heart · Time spent watching television (TV)<br>per 1 behaviour SD | ● | ● | +0.066 | +0.021 | -0.024 | -0.068 | -0.038 | -0.007 | +0.024 |
| Heart · IPAQ activity group<br>low vs high | · | ● | +0.088 | -0.006 | -0.100 | -0.194 | -0.161 | -0.053 | +0.054 |
| Heart · IPAQ activity group<br>moderate vs high | · | ● | -0.024 | -0.045 | -0.065 | -0.086 | -0.073 | -0.049 | -0.024 |
| Heart · Summed minutes activity<br>per 1 behaviour SD | · | ● | -0.002 | +0.008 | +0.017 | +0.027 | +0.047 | +0.007 | -0.032 |
| Heart · Summed MET minutes per week for all activity<br>per 1 behaviour SD | · | ● | +0.006 | +0.014 | +0.023 | +0.032 | +0.051 | +0.012 | -0.026 |
| Heart · Chest pain or discomfort<br>Yes / selected vs No / unselected | ● | · | +0.248 | +0.132 | +0.015 | -0.101 | +0.012 | +0.090 | +0.168 |
| Heart · Long-standing illness, disability or infirmity<br>Yes / selected vs No / unselected | ● | ● | +0.312 | +0.212 | +0.111 | +0.010 | +0.037 | +0.166 | +0.295 |
| Heart · Usual walking pace<br>None of the above vs Steady average pace | ● | ● | +0.017 | +0.287 | +0.558 | +0.828 | +0.200 | +0.324 | +0.447 |
| Heart · Usual walking pace<br>Slow pace vs Steady average pace | ● | ● | +0.203 | +0.202 | +0.201 | +0.200 | +0.211 | +0.245 | +0.278 |
| Heart · Usual walking pace<br>Brisk pace vs Steady average pace | ● | ● | -0.207 | -0.111 | -0.015 | +0.080 | +0.035 | -0.041 | -0.117 |
| Heart · Nap during day<br>Sometimes vs Never/rarely | · | ● | +0.159 | +0.081 | +0.003 | -0.074 | -0.054 | +0.021 | +0.097 |
| Heart · Nap during day<br>Usually vs Never/rarely | · | ● | +0.129 | +0.058 | -0.014 | -0.085 | -0.114 | +0.004 | +0.122 |
| Heart · Weekly activity: Pub or social club<br>Yes / selected vs No / unselected | · | ● | +0.060 | +0.027 | -0.005 | -0.038 | -0.082 | -0.009 | +0.065 |
| Heart · Employment: In paid employment or self-employed<br>No / unselected vs Yes / selected | ● | ● | +0.253 | +0.164 | +0.075 | -0.014 | +0.021 | +0.105 | +0.189 |
| Heart · Employment: Retired<br>Yes / selected vs No / unselected | ● | ● | +0.262 | +0.167 | +0.071 | -0.024 | +0.008 | +0.084 | +0.160 |
| Heart · Average total household income before tax<br>Less than 18,000 vs 31,000 to 51,999 | ● | · | +0.209 | +0.123 | +0.037 | -0.049 | +0.062 | +0.079 | +0.095 |
| Heart · Average total household income before tax<br>18,000 to 30,999 vs 31,000 to 51,999 | ● | · | +0.131 | +0.075 | +0.020 | -0.035 | +0.002 | +0.031 | +0.059 |
| Heart · Average total household income before tax<br>52,000 to 100,000 vs 31,000 to 51,999 | ● | · | -0.107 | -0.043 | +0.021 | +0.085 | +0.045 | +0.014 | -0.017 |
| Heart · Average total household income before tax<br>Greater than 100,000 vs 31,000 to 51,999 | ● | · | +0.003 | -0.015 | -0.033 | -0.052 | -0.009 | -0.066 | -0.124 |
| Immune · Long-standing illness, disability or infirmity<br>Yes / selected vs No / unselected | ● | · | +0.294 | +0.199 | +0.104 | +0.009 | +0.129 | +0.153 | +0.176 |



**Supplementary Fig. S23. Behaviour–organ associations across SRH and HPG levels.**
Columns show behaviour–organ-age-gap associations at Poor, Fair, Good and Excellent numeric SRH, and at HPG −1 SD, mean and +1 SD. Estimates are conditional contrasts from the original interaction models. Continuous behaviour effects are per behaviour SD; categorical effects use the labelled comparison. Colours and numbers show standardized organ-gap $\beta$. Dots in S/H (SRH/HPG) mark parent interactions passing Bonferroni correction across 7,964 tests; × denotes an unavailable estimate. Colour scales saturate at the labelled limits.

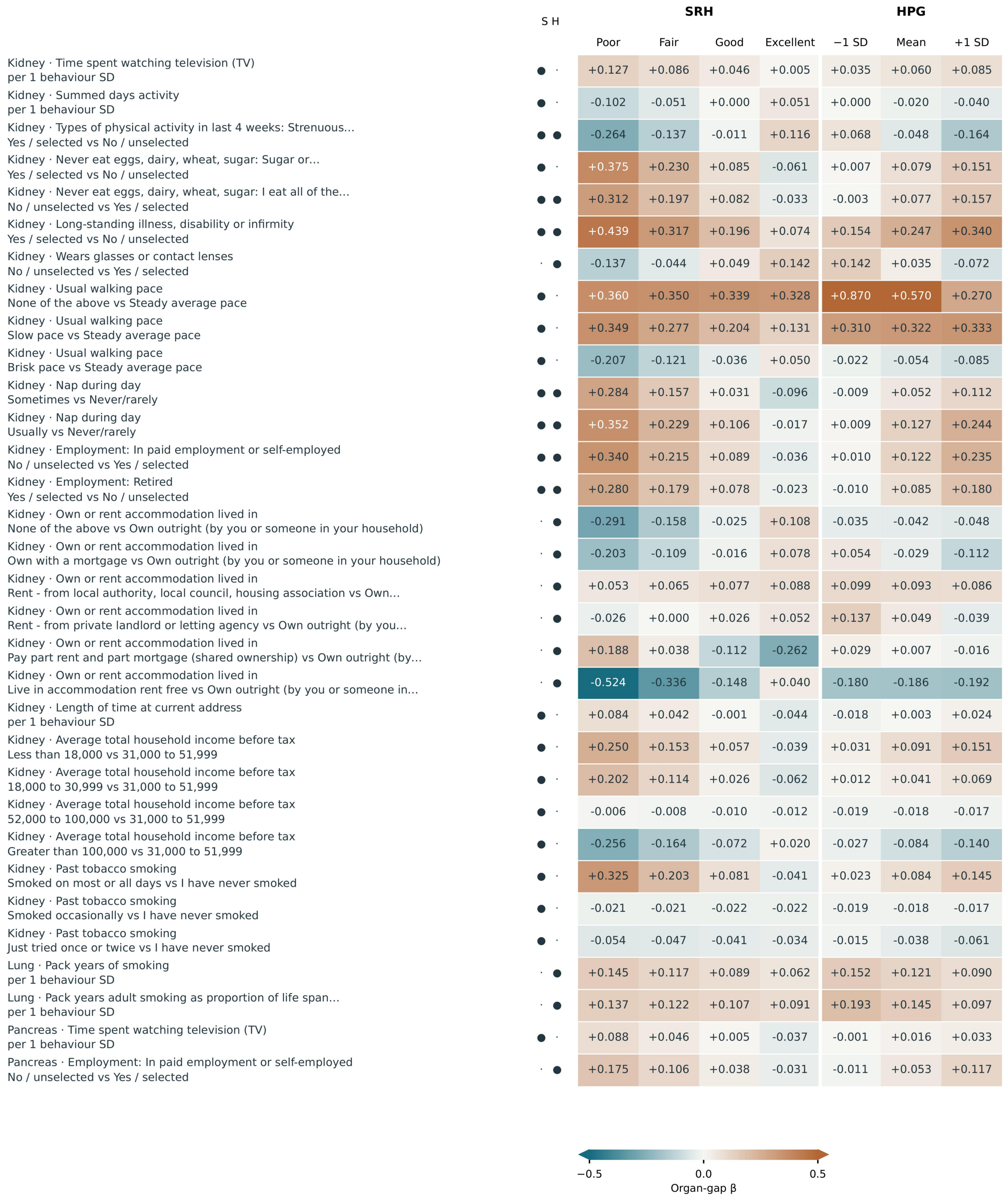

| | S | H | SRH | | | | HPG | | |
|---|---|---|---|---|---|---|---|---|---|
| | | | Poor | Fair | Good | Excellent | −1 SD | Mean | +1 SD |
| Kidney · Time spent watching television (TV)<br>per 1 behaviour SD | ● | · | +0.127 | +0.086 | +0.046 | +0.005 | +0.035 | +0.060 | +0.085 |
| Kidney · Summed days activity<br>per 1 behaviour SD | ● | · | -0.102 | -0.051 | +0.000 | +0.051 | +0.000 | -0.020 | -0.040 |
| Kidney · Types of physical activity in last 4 weeks: Strenuous…<br>Yes / selected vs No / unselected | ● | ● | -0.264 | -0.137 | -0.011 | +0.116 | +0.068 | -0.048 | -0.164 |
| Kidney · Never eat eggs, dairy, wheat, sugar: Sugar or…<br>Yes / selected vs No / unselected | ● | · | +0.375 | +0.230 | +0.085 | -0.061 | +0.007 | +0.079 | +0.151 |
| Kidney · Never eat eggs, dairy, wheat, sugar: I eat all of the…<br>No / unselected vs Yes / selected | ● | ● | +0.312 | +0.197 | +0.082 | -0.033 | -0.003 | +0.077 | +0.157 |
| Kidney · Long-standing illness, disability or infirmity<br>Yes / selected vs No / unselected | ● | ● | +0.439 | +0.317 | +0.196 | +0.074 | +0.154 | +0.247 | +0.340 |
| Kidney · Wears glasses or contact lenses<br>No / unselected vs Yes / selected | · | ● | -0.137 | -0.044 | +0.049 | +0.142 | +0.142 | +0.035 | -0.072 |
| Kidney · Usual walking pace<br>None of the above vs Steady average pace | ● | · | +0.360 | +0.350 | +0.339 | +0.328 | +0.870 | +0.570 | +0.270 |
| Kidney · Usual walking pace<br>Slow pace vs Steady average pace | ● | · | +0.349 | +0.277 | +0.204 | +0.131 | +0.310 | +0.322 | +0.333 |
| Kidney · Usual walking pace<br>Brisk pace vs Steady average pace | ● | · | -0.207 | -0.121 | -0.036 | +0.050 | -0.022 | -0.054 | -0.085 |
| Kidney · Nap during day<br>Sometimes vs Never/rarely | ● | ● | +0.284 | +0.157 | +0.031 | -0.096 | -0.009 | +0.052 | +0.112 |
| Kidney · Nap during day<br>Usually vs Never/rarely | ● | ● | +0.352 | +0.229 | +0.106 | -0.017 | +0.009 | +0.127 | +0.244 |
| Kidney · Employment: In paid employment or self-employed<br>No / unselected vs Yes / selected | ● | ● | +0.340 | +0.215 | +0.089 | -0.036 | +0.010 | +0.122 | +0.235 |
| Kidney · Employment: Retired<br>Yes / selected vs No / unselected | ● | ● | +0.280 | +0.179 | +0.078 | -0.023 | -0.010 | +0.085 | +0.180 |
| Kidney · Own or rent accommodation lived in<br>None of the above vs Own outright (by you or someone in your household) | · | ● | -0.291 | -0.158 | -0.025 | +0.108 | -0.035 | -0.042 | -0.048 |
| Kidney · Own or rent accommodation lived in<br>Own with a mortgage vs Own outright (by you or someone in your household) | · | ● | -0.203 | -0.109 | -0.016 | +0.078 | +0.054 | -0.029 | -0.112 |
| Kidney · Own or rent accommodation lived in<br>Rent - from local authority, local council, housing association vs Own… | · | ● | +0.053 | +0.065 | +0.077 | +0.088 | +0.099 | +0.093 | +0.086 |
| Kidney · Own or rent accommodation lived in<br>Rent - from private landlord or letting agency vs Own outright (by you… | · | ● | -0.026 | +0.000 | +0.026 | +0.052 | +0.137 | +0.049 | -0.039 |
| Kidney · Own or rent accommodation lived in<br>Pay part rent and part mortgage (shared ownership) vs Own outright (by… | · | ● | +0.188 | +0.038 | -0.112 | -0.262 | +0.029 | +0.007 | -0.016 |
| Kidney · Own or rent accommodation lived in<br>Live in accommodation rent free vs Own outright (by you or someone in… | · | ● | -0.524 | -0.336 | -0.148 | +0.040 | -0.180 | -0.186 | -0.192 |
| Kidney · Length of time at current address<br>per 1 behaviour SD | ● | · | +0.084 | +0.042 | -0.001 | -0.044 | -0.018 | +0.003 | +0.024 |
| Kidney · Average total household income before tax<br>Less than 18,000 vs 31,000 to 51,999 | ● | · | +0.250 | +0.153 | +0.057 | -0.039 | +0.031 | +0.091 | +0.151 |
| Kidney · Average total household income before tax<br>18,000 to 30,999 vs 31,000 to 51,999 | ● | · | +0.202 | +0.114 | +0.026 | -0.062 | +0.012 | +0.041 | +0.069 |
| Kidney · Average total household income before tax<br>52,000 to 100,000 vs 31,000 to 51,999 | ● | · | -0.006 | -0.008 | -0.010 | -0.012 | -0.019 | -0.018 | -0.017 |
| Kidney · Average total household income before tax<br>Greater than 100,000 vs 31,000 to 51,999 | ● | · | -0.256 | -0.164 | -0.072 | +0.020 | -0.027 | -0.084 | -0.140 |
| Kidney · Past tobacco smoking<br>Smoked on most or all days vs I have never smoked | ● | · | +0.325 | +0.203 | +0.081 | -0.041 | +0.023 | +0.084 | +0.145 |
| Kidney · Past tobacco smoking<br>Smoked occasionally vs I have never smoked | ● | · | -0.021 | -0.021 | -0.022 | -0.022 | -0.019 | -0.018 | -0.017 |
| Kidney · Past tobacco smoking<br>Just tried once or twice vs I have never smoked | ● | · | -0.054 | -0.047 | -0.041 | -0.034 | -0.015 | -0.038 | -0.061 |
| Lung · Pack years of smoking<br>per 1 behaviour SD | · | ● | +0.145 | +0.117 | +0.089 | +0.062 | +0.152 | +0.121 | +0.090 |
| Lung · Pack years adult smoking as proportion of life span…<br>per 1 behaviour SD | · | ● | +0.137 | +0.122 | +0.107 | +0.091 | +0.193 | +0.145 | +0.097 |
| Pancreas · Time spent watching television (TV)<br>per 1 behaviour SD | ● | · | +0.088 | +0.046 | +0.005 | -0.037 | -0.001 | +0.016 | +0.033 |
| Pancreas · Employment: In paid employment or self-employed<br>No / unselected vs Yes / selected | · | ● | +0.175 | +0.106 | +0.038 | -0.031 | -0.011 | +0.053 | +0.117 |



**Supplementary Fig. S23. Behaviour–organ associations across SRH and HPG levels (continued, page 2 of 2).** Rows show additional behavioural contrasts using the same models and colour scales. Numbers give standardized organ-gap coefficients; dots in S/H identify Bonferroni-significant parent interactions and × denotes an unavailable estimate.

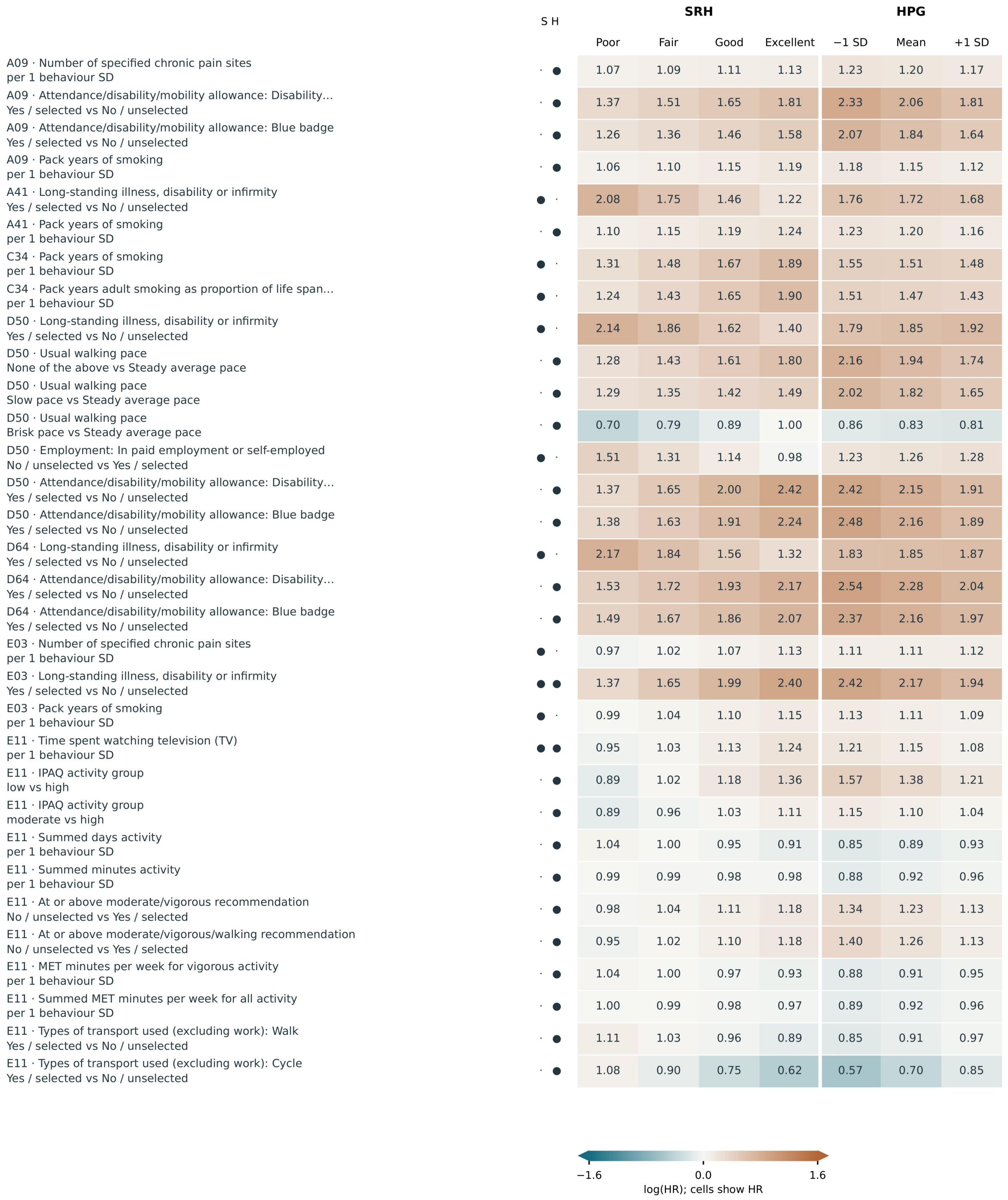

| | S | H | SRH | | | | HPG | | |
|---|---|---|---|---|---|---|---|---|---|
| | | | Poor | Fair | Good | Excellent | −1 SD | Mean | +1 SD |
| A09 · Number of specified chronic pain sites<br>per 1 behaviour SD | · | ● | 1.07 | 1.09 | 1.11 | 1.13 | 1.23 | 1.20 | 1.17 |
| A09 · Attendance/disability/mobility allowance: Disability…<br>Yes / selected vs No / unselected | · | ● | 1.37 | 1.51 | 1.65 | 1.81 | 2.33 | 2.06 | 1.81 |
| A09 · Attendance/disability/mobility allowance: Blue badge<br>Yes / selected vs No / unselected | · | ● | 1.26 | 1.36 | 1.46 | 1.58 | 2.07 | 1.84 | 1.64 |
| A09 · Pack years of smoking<br>per 1 behaviour SD | · | ● | 1.06 | 1.10 | 1.15 | 1.19 | 1.18 | 1.15 | 1.12 |
| A41 · Long-standing illness, disability or infirmity<br>Yes / selected vs No / unselected | ● | · | 2.08 | 1.75 | 1.46 | 1.22 | 1.76 | 1.72 | 1.68 |
| A41 · Pack years of smoking<br>per 1 behaviour SD | · | ● | 1.10 | 1.15 | 1.19 | 1.24 | 1.23 | 1.20 | 1.16 |
| C34 · Pack years of smoking<br>per 1 behaviour SD | ● | · | 1.31 | 1.48 | 1.67 | 1.89 | 1.55 | 1.51 | 1.48 |
| C34 · Pack years adult smoking as proportion of life span…<br>per 1 behaviour SD | ● | · | 1.24 | 1.43 | 1.65 | 1.90 | 1.51 | 1.47 | 1.43 |
| D50 · Long-standing illness, disability or infirmity<br>Yes / selected vs No / unselected | ● | · | 2.14 | 1.86 | 1.62 | 1.40 | 1.79 | 1.85 | 1.92 |
| D50 · Usual walking pace<br>None of the above vs Steady average pace | · | ● | 1.28 | 1.43 | 1.61 | 1.80 | 2.16 | 1.94 | 1.74 |
| D50 · Usual walking pace<br>Slow pace vs Steady average pace | · | ● | 1.29 | 1.35 | 1.42 | 1.49 | 2.02 | 1.82 | 1.65 |
| D50 · Usual walking pace<br>Brisk pace vs Steady average pace | · | ● | 0.70 | 0.79 | 0.89 | 1.00 | 0.86 | 0.83 | 0.81 |
| D50 · Employment: In paid employment or self-employed<br>No / unselected vs Yes / selected | ● | · | 1.51 | 1.31 | 1.14 | 0.98 | 1.23 | 1.26 | 1.28 |
| D50 · Attendance/disability/mobility allowance: Disability…<br>Yes / selected vs No / unselected | · | ● | 1.37 | 1.65 | 2.00 | 2.42 | 2.42 | 2.15 | 1.91 |
| D50 · Attendance/disability/mobility allowance: Blue badge<br>Yes / selected vs No / unselected | · | ● | 1.38 | 1.63 | 1.91 | 2.24 | 2.48 | 2.16 | 1.89 |
| D64 · Long-standing illness, disability or infirmity<br>Yes / selected vs No / unselected | ● | · | 2.17 | 1.84 | 1.56 | 1.32 | 1.83 | 1.85 | 1.87 |
| D64 · Attendance/disability/mobility allowance: Disability…<br>Yes / selected vs No / unselected | · | ● | 1.53 | 1.72 | 1.93 | 2.17 | 2.54 | 2.28 | 2.04 |
| D64 · Attendance/disability/mobility allowance: Blue badge<br>Yes / selected vs No / unselected | · | ● | 1.49 | 1.67 | 1.86 | 2.07 | 2.37 | 2.16 | 1.97 |
| E03 · Number of specified chronic pain sites<br>per 1 behaviour SD | ● | · | 0.97 | 1.02 | 1.07 | 1.13 | 1.11 | 1.11 | 1.12 |
| E03 · Long-standing illness, disability or infirmity<br>Yes / selected vs No / unselected | ● | ● | 1.37 | 1.65 | 1.99 | 2.40 | 2.42 | 2.17 | 1.94 |
| E03 · Pack years of smoking<br>per 1 behaviour SD | ● | · | 0.99 | 1.04 | 1.10 | 1.15 | 1.13 | 1.11 | 1.09 |
| E11 · Time spent watching television (TV)<br>per 1 behaviour SD | ● | ● | 0.95 | 1.03 | 1.13 | 1.24 | 1.21 | 1.15 | 1.08 |
| E11 · IPAQ activity group<br>low vs high | · | ● | 0.89 | 1.02 | 1.18 | 1.36 | 1.57 | 1.38 | 1.21 |
| E11 · IPAQ activity group<br>moderate vs high | · | ● | 0.89 | 0.96 | 1.03 | 1.11 | 1.15 | 1.10 | 1.04 |
| E11 · Summed days activity<br>per 1 behaviour SD | · | ● | 1.04 | 1.00 | 0.95 | 0.91 | 0.85 | 0.89 | 0.93 |
| E11 · Summed minutes activity<br>per 1 behaviour SD | · | ● | 0.99 | 0.99 | 0.98 | 0.98 | 0.88 | 0.92 | 0.96 |
| E11 · At or above moderate/vigorous recommendation<br>No / unselected vs Yes / selected | · | ● | 0.98 | 1.04 | 1.11 | 1.18 | 1.34 | 1.23 | 1.13 |
| E11 · At or above moderate/vigorous/walking recommendation<br>No / unselected vs Yes / selected | · | ● | 0.95 | 1.02 | 1.10 | 1.18 | 1.40 | 1.26 | 1.13 |
| E11 · MET minutes per week for vigorous activity<br>per 1 behaviour SD | · | ● | 1.04 | 1.00 | 0.97 | 0.93 | 0.88 | 0.91 | 0.95 |
| E11 · Summed MET minutes per week for all activity<br>per 1 behaviour SD | · | ● | 1.00 | 0.99 | 0.98 | 0.97 | 0.89 | 0.92 | 0.96 |
| E11 · Types of transport used (excluding work): Walk<br>Yes / selected vs No / unselected | · | ● | 1.11 | 1.03 | 0.96 | 0.89 | 0.85 | 0.91 | 0.97 |
| E11 · Types of transport used (excluding work): Cycle<br>Yes / selected vs No / unselected | · | ● | 1.08 | 0.90 | 0.75 | 0.62 | 0.57 | 0.70 | 0.85 |



**Supplementary Fig. S24. Behaviour–disease associations across SRH and HPG levels.**
Columns show behaviour–disease associations at Poor, Fair, Good and Excellent numeric SRH, and at HPG −1 SD, mean and +1 SD. Estimates are conditional contrasts from the original interaction models. Continuous behaviour effects are per behaviour SD; categorical effects use the labelled comparison. Numbers show hazard ratios and colours encode log(HR). Dots in S/H (SRH/HPG) mark parent interactions passing Bonferroni correction across 32,580 tests; × denotes an unavailable estimate. Colour scales saturate at the labelled limits.

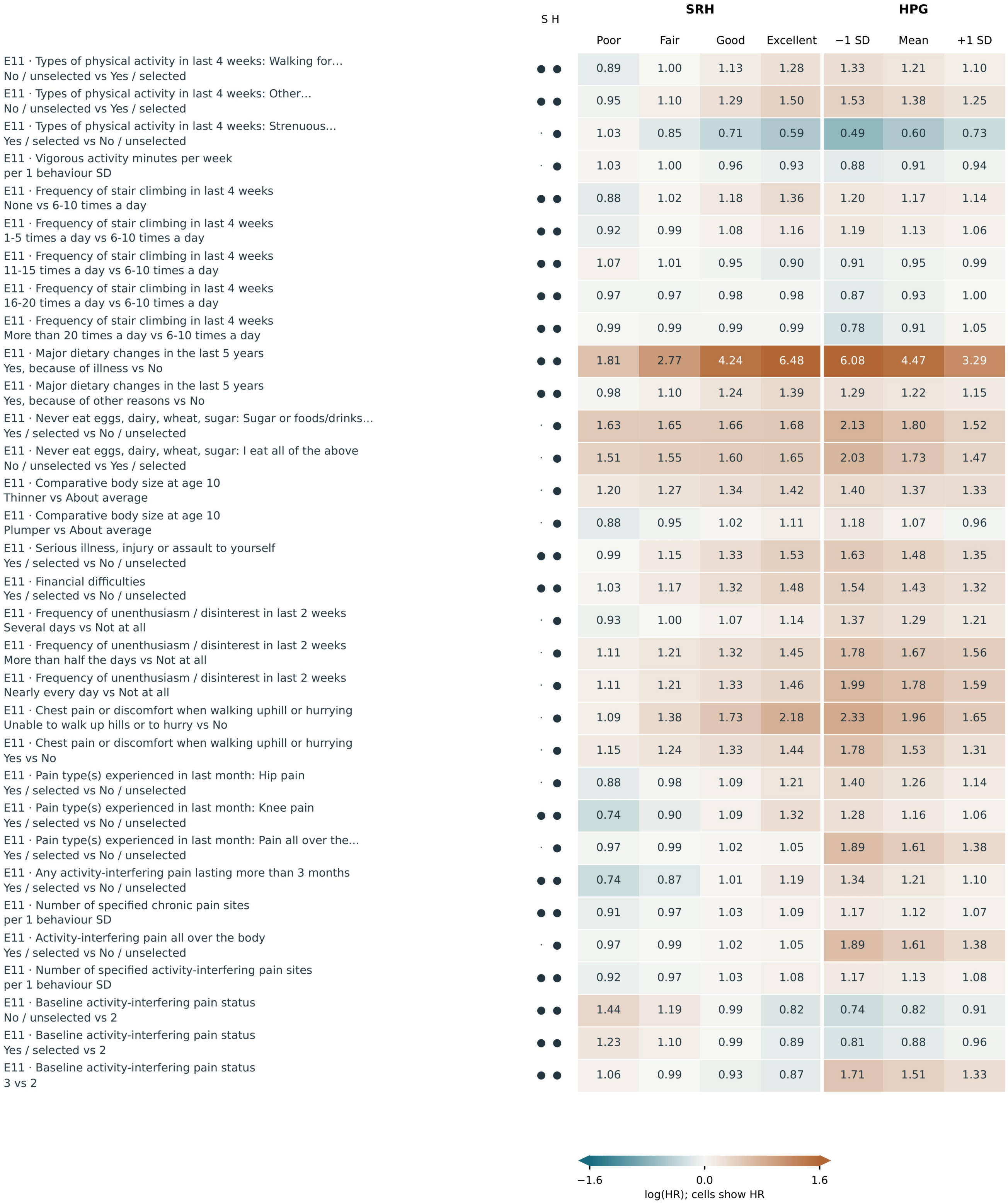

| | S | H | SRH | | | | HPG | | |
|---|---|---|---|---|---|---|---|---|---|
| | | | Poor | Fair | Good | Excellent | −1 SD | Mean | +1 SD |
| E11 · Types of physical activity in last 4 weeks: Walking for…<br>No / unselected vs Yes / selected | ● | ● | 0.89 | 1.00 | 1.13 | 1.28 | 1.33 | 1.21 | 1.10 |
| E11 · Types of physical activity in last 4 weeks: Other…<br>No / unselected vs Yes / selected | ● | ● | 0.95 | 1.10 | 1.29 | 1.50 | 1.53 | 1.38 | 1.25 |
| E11 · Types of physical activity in last 4 weeks: Strenuous…<br>Yes / selected vs No / unselected | · | ● | 1.03 | 0.85 | 0.71 | 0.59 | 0.49 | 0.60 | 0.73 |
| E11 · Vigorous activity minutes per week<br>per 1 behaviour SD | · | ● | 1.03 | 1.00 | 0.96 | 0.93 | 0.88 | 0.91 | 0.94 |
| E11 · Frequency of stair climbing in last 4 weeks<br>None vs 6-10 times a day | ● | ● | 0.88 | 1.02 | 1.18 | 1.36 | 1.20 | 1.17 | 1.14 |
| E11 · Frequency of stair climbing in last 4 weeks<br>1-5 times a day vs 6-10 times a day | ● | ● | 0.92 | 0.99 | 1.08 | 1.16 | 1.19 | 1.13 | 1.06 |
| E11 · Frequency of stair climbing in last 4 weeks<br>11-15 times a day vs 6-10 times a day | ● | ● | 1.07 | 1.01 | 0.95 | 0.90 | 0.91 | 0.95 | 0.99 |
| E11 · Frequency of stair climbing in last 4 weeks<br>16-20 times a day vs 6-10 times a day | ● | ● | 0.97 | 0.97 | 0.98 | 0.98 | 0.87 | 0.93 | 1.00 |
| E11 · Frequency of stair climbing in last 4 weeks<br>More than 20 times a day vs 6-10 times a day | ● | ● | 0.99 | 0.99 | 0.99 | 0.99 | 0.78 | 0.91 | 1.05 |
| E11 · Major dietary changes in the last 5 years<br>Yes, because of illness vs No | ● | ● | 1.81 | 2.77 | 4.24 | 6.48 | 6.08 | 4.47 | 3.29 |
| E11 · Major dietary changes in the last 5 years<br>Yes, because of other reasons vs No | ● | ● | 0.98 | 1.10 | 1.24 | 1.39 | 1.29 | 1.22 | 1.15 |
| E11 · Never eat eggs, dairy, wheat, sugar: Sugar or foods/drinks…<br>Yes / selected vs No / unselected | · | ● | 1.63 | 1.65 | 1.66 | 1.68 | 2.13 | 1.80 | 1.52 |
| E11 · Never eat eggs, dairy, wheat, sugar: I eat all of the above<br>No / unselected vs Yes / selected | · | ● | 1.51 | 1.55 | 1.60 | 1.65 | 2.03 | 1.73 | 1.47 |
| E11 · Comparative body size at age 10<br>Thinner vs About average | · | ● | 1.20 | 1.27 | 1.34 | 1.42 | 1.40 | 1.37 | 1.33 |
| E11 · Comparative body size at age 10<br>Plumper vs About average | · | ● | 0.88 | 0.95 | 1.02 | 1.11 | 1.18 | 1.07 | 0.96 |
| E11 · Serious illness, injury or assault to yourself<br>Yes / selected vs No / unselected | ● | ● | 0.99 | 1.15 | 1.33 | 1.53 | 1.63 | 1.48 | 1.35 |
| E11 · Financial difficulties<br>Yes / selected vs No / unselected | ● | ● | 1.03 | 1.17 | 1.32 | 1.48 | 1.54 | 1.43 | 1.32 |
| E11 · Frequency of unenthusiasm / disinterest in last 2 weeks<br>Several days vs Not at all | · | ● | 0.93 | 1.00 | 1.07 | 1.14 | 1.37 | 1.29 | 1.21 |
| E11 · Frequency of unenthusiasm / disinterest in last 2 weeks<br>More than half the days vs Not at all | · | ● | 1.11 | 1.21 | 1.32 | 1.45 | 1.78 | 1.67 | 1.56 |
| E11 · Frequency of unenthusiasm / disinterest in last 2 weeks<br>Nearly every day vs Not at all | · | ● | 1.11 | 1.21 | 1.33 | 1.46 | 1.99 | 1.78 | 1.59 |
| E11 · Chest pain or discomfort when walking uphill or hurrying<br>Unable to walk up hills or to hurry vs No | · | ● | 1.09 | 1.38 | 1.73 | 2.18 | 2.33 | 1.96 | 1.65 |
| E11 · Chest pain or discomfort when walking uphill or hurrying<br>Yes vs No | · | ● | 1.15 | 1.24 | 1.33 | 1.44 | 1.78 | 1.53 | 1.31 |
| E11 · Pain type(s) experienced in last month: Hip pain<br>Yes / selected vs No / unselected | · | ● | 0.88 | 0.98 | 1.09 | 1.21 | 1.40 | 1.26 | 1.14 |
| E11 · Pain type(s) experienced in last month: Knee pain<br>Yes / selected vs No / unselected | ● | ● | 0.74 | 0.90 | 1.09 | 1.32 | 1.28 | 1.16 | 1.06 |
| E11 · Pain type(s) experienced in last month: Pain all over the…<br>Yes / selected vs No / unselected | · | ● | 0.97 | 0.99 | 1.02 | 1.05 | 1.89 | 1.61 | 1.38 |
| E11 · Any activity-interfering pain lasting more than 3 months<br>Yes / selected vs No / unselected | ● | ● | 0.74 | 0.87 | 1.01 | 1.19 | 1.34 | 1.21 | 1.10 |
| E11 · Number of specified chronic pain sites<br>per 1 behaviour SD | ● | ● | 0.91 | 0.97 | 1.03 | 1.09 | 1.17 | 1.12 | 1.07 |
| E11 · Activity-interfering pain all over the body<br>Yes / selected vs No / unselected | · | ● | 0.97 | 0.99 | 1.02 | 1.05 | 1.89 | 1.61 | 1.38 |
| E11 · Number of specified activity-interfering pain sites<br>per 1 behaviour SD | ● | ● | 0.92 | 0.97 | 1.03 | 1.08 | 1.17 | 1.13 | 1.08 |
| E11 · Baseline activity-interfering pain status<br>No / unselected vs 2 | ● | ● | 1.44 | 1.19 | 0.99 | 0.82 | 0.74 | 0.82 | 0.91 |
| E11 · Baseline activity-interfering pain status<br>Yes / selected vs 2 | ● | ● | 1.23 | 1.10 | 0.99 | 0.89 | 0.81 | 0.88 | 0.96 |
| E11 · Baseline activity-interfering pain status<br>3 vs 2 | ● | ● | 1.06 | 0.99 | 0.93 | 0.87 | 1.71 | 1.51 | 1.33 |

−1.6 0.0 1.6
log(HR); cells show HR

**Supplementary Fig. S24. Behaviour–disease associations across SRH and HPG levels (continued, page 2 of 17).** Rows show additional behavioural contrasts using the same models and colour scales. Numbers give hazard ratios; dots in S/H identify Bonferroni-significant parent interactions and × denotes an unavailable estimate.

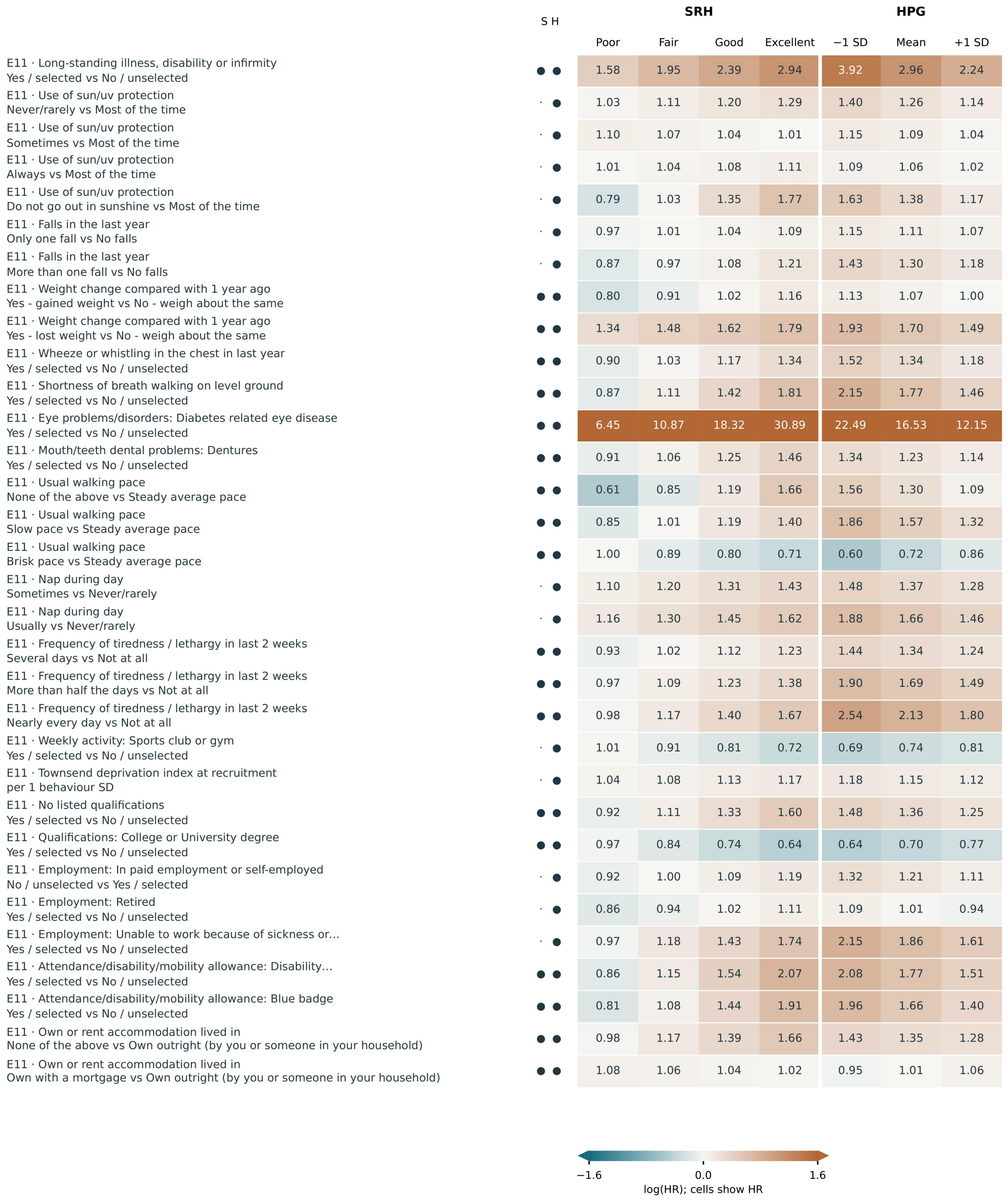

| | S | H | SRH | | | | HPG | | |
|---|---|---|---|---|---|---|---|---|---|
| | | | Poor | Fair | Good | Excellent | −1 SD | Mean | +1 SD |
| E11 · Long-standing illness, disability or infirmity<br>Yes / selected vs No / unselected | ● | ● | 1.58 | 1.95 | 2.39 | 2.94 | 3.92 | 2.96 | 2.24 |
| E11 · Use of sun/uv protection<br>Never/rarely vs Most of the time | · | ● | 1.03 | 1.11 | 1.20 | 1.29 | 1.40 | 1.26 | 1.14 |
| E11 · Use of sun/uv protection<br>Sometimes vs Most of the time | · | ● | 1.10 | 1.07 | 1.04 | 1.01 | 1.15 | 1.09 | 1.04 |
| E11 · Use of sun/uv protection<br>Always vs Most of the time | · | ● | 1.01 | 1.04 | 1.08 | 1.11 | 1.09 | 1.06 | 1.02 |
| E11 · Use of sun/uv protection<br>Do not go out in sunshine vs Most of the time | · | ● | 0.79 | 1.03 | 1.35 | 1.77 | 1.63 | 1.38 | 1.17 |
| E11 · Falls in the last year<br>Only one fall vs No falls | · | ● | 0.97 | 1.01 | 1.04 | 1.09 | 1.15 | 1.11 | 1.07 |
| E11 · Falls in the last year<br>More than one fall vs No falls | · | ● | 0.87 | 0.97 | 1.08 | 1.21 | 1.43 | 1.30 | 1.18 |
| E11 · Weight change compared with 1 year ago<br>Yes - gained weight vs No - weigh about the same | ● | ● | 0.80 | 0.91 | 1.02 | 1.16 | 1.13 | 1.07 | 1.00 |
| E11 · Weight change compared with 1 year ago<br>Yes - lost weight vs No - weigh about the same | ● | ● | 1.34 | 1.48 | 1.62 | 1.79 | 1.93 | 1.70 | 1.49 |
| E11 · Wheeze or whistling in the chest in last year<br>Yes / selected vs No / unselected | ● | ● | 0.90 | 1.03 | 1.17 | 1.34 | 1.52 | 1.34 | 1.18 |
| E11 · Shortness of breath walking on level ground<br>Yes / selected vs No / unselected | ● | ● | 0.87 | 1.11 | 1.42 | 1.81 | 2.15 | 1.77 | 1.46 |
| E11 · Eye problems/disorders: Diabetes related eye disease<br>Yes / selected vs No / unselected | ● | ● | 6.45 | 10.87 | 18.32 | 30.89 | 22.49 | 16.53 | 12.15 |
| E11 · Mouth/teeth dental problems: Dentures<br>Yes / selected vs No / unselected | ● | ● | 0.91 | 1.06 | 1.25 | 1.46 | 1.34 | 1.23 | 1.14 |
| E11 · Usual walking pace<br>None of the above vs Steady average pace | ● | ● | 0.61 | 0.85 | 1.19 | 1.66 | 1.56 | 1.30 | 1.09 |
| E11 · Usual walking pace<br>Slow pace vs Steady average pace | ● | ● | 0.85 | 1.01 | 1.19 | 1.40 | 1.86 | 1.57 | 1.32 |
| E11 · Usual walking pace<br>Brisk pace vs Steady average pace | ● | ● | 1.00 | 0.89 | 0.80 | 0.71 | 0.60 | 0.72 | 0.86 |
| E11 · Nap during day<br>Sometimes vs Never/rarely | · | ● | 1.10 | 1.20 | 1.31 | 1.43 | 1.48 | 1.37 | 1.28 |
| E11 · Nap during day<br>Usually vs Never/rarely | · | ● | 1.16 | 1.30 | 1.45 | 1.62 | 1.88 | 1.66 | 1.46 |
| E11 · Frequency of tiredness / lethargy in last 2 weeks<br>Several days vs Not at all | ● | ● | 0.93 | 1.02 | 1.12 | 1.23 | 1.44 | 1.34 | 1.24 |
| E11 · Frequency of tiredness / lethargy in last 2 weeks<br>More than half the days vs Not at all | ● | ● | 0.97 | 1.09 | 1.23 | 1.38 | 1.90 | 1.69 | 1.49 |
| E11 · Frequency of tiredness / lethargy in last 2 weeks<br>Nearly every day vs Not at all | ● | ● | 0.98 | 1.17 | 1.40 | 1.67 | 2.54 | 2.13 | 1.80 |
| E11 · Weekly activity: Sports club or gym<br>Yes / selected vs No / unselected | · | ● | 1.01 | 0.91 | 0.81 | 0.72 | 0.69 | 0.74 | 0.81 |
| E11 · Townsend deprivation index at recruitment<br>per 1 behaviour SD | · | ● | 1.04 | 1.08 | 1.13 | 1.17 | 1.18 | 1.15 | 1.12 |
| E11 · No listed qualifications<br>Yes / selected vs No / unselected | ● | ● | 0.92 | 1.11 | 1.33 | 1.60 | 1.48 | 1.36 | 1.25 |
| E11 · Qualifications: College or University degree<br>Yes / selected vs No / unselected | ● | ● | 0.97 | 0.84 | 0.74 | 0.64 | 0.64 | 0.70 | 0.77 |
| E11 · Employment: In paid employment or self-employed<br>No / unselected vs Yes / selected | · | ● | 0.92 | 1.00 | 1.09 | 1.19 | 1.32 | 1.21 | 1.11 |
| E11 · Employment: Retired<br>Yes / selected vs No / unselected | · | ● | 0.86 | 0.94 | 1.02 | 1.11 | 1.09 | 1.01 | 0.94 |
| E11 · Employment: Unable to work because of sickness or…<br>Yes / selected vs No / unselected | · | ● | 0.97 | 1.18 | 1.43 | 1.74 | 2.15 | 1.86 | 1.61 |
| E11 · Attendance/disability/mobility allowance: Disability…<br>Yes / selected vs No / unselected | ● | ● | 0.86 | 1.15 | 1.54 | 2.07 | 2.08 | 1.77 | 1.51 |
| E11 · Attendance/disability/mobility allowance: Blue badge<br>Yes / selected vs No / unselected | ● | ● | 0.81 | 1.08 | 1.44 | 1.91 | 1.96 | 1.66 | 1.40 |
| E11 · Own or rent accommodation lived in<br>None of the above vs Own outright (by you or someone in your household) | ● | ● | 0.98 | 1.17 | 1.39 | 1.66 | 1.43 | 1.35 | 1.28 |
| E11 · Own or rent accommodation lived in<br>Own with a mortgage vs Own outright (by you or someone in your household) | ● | ● | 1.08 | 1.06 | 1.04 | 1.02 | 0.95 | 1.01 | 1.06 |



**Supplementary Fig. S24. Behaviour–disease associations across SRH and HPG levels (continued, page 3 of 17).** Rows show additional behavioural contrasts using the same models and colour scales. Numbers give hazard ratios; dots in S/H identify Bonferroni-significant parent interactions and × denotes an unavailable estimate.

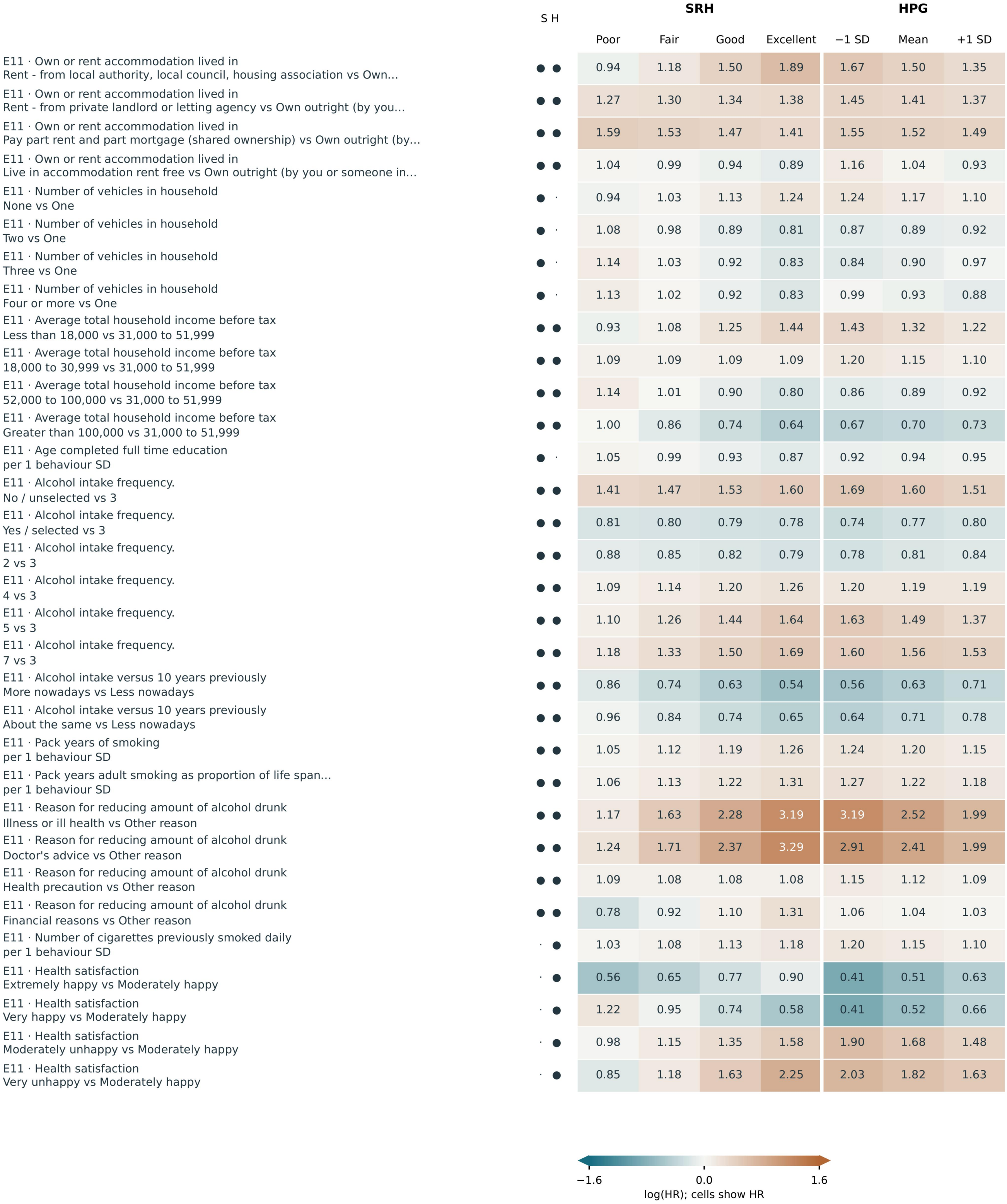

| | S | H | SRH | | | | HPG | | |
|---|---|---|---|---|---|---|---|---|---|
| | | | Poor | Fair | Good | Excellent | −1 SD | Mean | +1 SD |
| E11 · Own or rent accommodation lived in<br>Rent - from local authority, local council, housing association vs Own… | ● | ● | 0.94 | 1.18 | 1.50 | 1.89 | 1.67 | 1.50 | 1.35 |
| E11 · Own or rent accommodation lived in<br>Rent - from private landlord or letting agency vs Own outright (by you… | ● | ● | 1.27 | 1.30 | 1.34 | 1.38 | 1.45 | 1.41 | 1.37 |
| E11 · Own or rent accommodation lived in<br>Pay part rent and part mortgage (shared ownership) vs Own outright (by… | ● | ● | 1.59 | 1.53 | 1.47 | 1.41 | 1.55 | 1.52 | 1.49 |
| E11 · Own or rent accommodation lived in<br>Live in accommodation rent free vs Own outright (by you or someone in… | ● | ● | 1.04 | 0.99 | 0.94 | 0.89 | 1.16 | 1.04 | 0.93 |
| E11 · Number of vehicles in household<br>None vs One | ● | · | 0.94 | 1.03 | 1.13 | 1.24 | 1.24 | 1.17 | 1.10 |
| E11 · Number of vehicles in household<br>Two vs One | ● | · | 1.08 | 0.98 | 0.89 | 0.81 | 0.87 | 0.89 | 0.92 |
| E11 · Number of vehicles in household<br>Three vs One | ● | · | 1.14 | 1.03 | 0.92 | 0.83 | 0.84 | 0.90 | 0.97 |
| E11 · Number of vehicles in household<br>Four or more vs One | ● | · | 1.13 | 1.02 | 0.92 | 0.83 | 0.99 | 0.93 | 0.88 |
| E11 · Average total household income before tax<br>Less than 18,000 vs 31,000 to 51,999 | ● | ● | 0.93 | 1.08 | 1.25 | 1.44 | 1.43 | 1.32 | 1.22 |
| E11 · Average total household income before tax<br>18,000 to 30,999 vs 31,000 to 51,999 | ● | ● | 1.09 | 1.09 | 1.09 | 1.09 | 1.20 | 1.15 | 1.10 |
| E11 · Average total household income before tax<br>52,000 to 100,000 vs 31,000 to 51,999 | ● | ● | 1.14 | 1.01 | 0.90 | 0.80 | 0.86 | 0.89 | 0.92 |
| E11 · Average total household income before tax<br>Greater than 100,000 vs 31,000 to 51,999 | ● | ● | 1.00 | 0.86 | 0.74 | 0.64 | 0.67 | 0.70 | 0.73 |
| E11 · Age completed full time education<br>per 1 behaviour SD | ● | · | 1.05 | 0.99 | 0.93 | 0.87 | 0.92 | 0.94 | 0.95 |
| E11 · Alcohol intake frequency.<br>No / unselected vs 3 | ● | ● | 1.41 | 1.47 | 1.53 | 1.60 | 1.69 | 1.60 | 1.51 |
| E11 · Alcohol intake frequency.<br>Yes / selected vs 3 | ● | ● | 0.81 | 0.80 | 0.79 | 0.78 | 0.74 | 0.77 | 0.80 |
| E11 · Alcohol intake frequency.<br>2 vs 3 | ● | ● | 0.88 | 0.85 | 0.82 | 0.79 | 0.78 | 0.81 | 0.84 |
| E11 · Alcohol intake frequency.<br>4 vs 3 | ● | ● | 1.09 | 1.14 | 1.20 | 1.26 | 1.20 | 1.19 | 1.19 |
| E11 · Alcohol intake frequency.<br>5 vs 3 | ● | ● | 1.10 | 1.26 | 1.44 | 1.64 | 1.63 | 1.49 | 1.37 |
| E11 · Alcohol intake frequency.<br>7 vs 3 | ● | ● | 1.18 | 1.33 | 1.50 | 1.69 | 1.60 | 1.56 | 1.53 |
| E11 · Alcohol intake versus 10 years previously<br>More nowadays vs Less nowadays | ● | ● | 0.86 | 0.74 | 0.63 | 0.54 | 0.56 | 0.63 | 0.71 |
| E11 · Alcohol intake versus 10 years previously<br>About the same vs Less nowadays | ● | ● | 0.96 | 0.84 | 0.74 | 0.65 | 0.64 | 0.71 | 0.78 |
| E11 · Pack years of smoking<br>per 1 behaviour SD | ● | ● | 1.05 | 1.12 | 1.19 | 1.26 | 1.24 | 1.20 | 1.15 |
| E11 · Pack years adult smoking as proportion of life span…<br>per 1 behaviour SD | ● | ● | 1.06 | 1.13 | 1.22 | 1.31 | 1.27 | 1.22 | 1.18 |
| E11 · Reason for reducing amount of alcohol drunk<br>Illness or ill health vs Other reason | ● | ● | 1.17 | 1.63 | 2.28 | 3.19 | 3.19 | 2.52 | 1.99 |
| E11 · Reason for reducing amount of alcohol drunk<br>Doctor's advice vs Other reason | ● | ● | 1.24 | 1.71 | 2.37 | 3.29 | 2.91 | 2.41 | 1.99 |
| E11 · Reason for reducing amount of alcohol drunk<br>Health precaution vs Other reason | ● | ● | 1.09 | 1.08 | 1.08 | 1.08 | 1.15 | 1.12 | 1.09 |
| E11 · Reason for reducing amount of alcohol drunk<br>Financial reasons vs Other reason | ● | ● | 0.78 | 0.92 | 1.10 | 1.31 | 1.06 | 1.04 | 1.03 |
| E11 · Number of cigarettes previously smoked daily<br>per 1 behaviour SD | · | ● | 1.03 | 1.08 | 1.13 | 1.18 | 1.20 | 1.15 | 1.10 |
| E11 · Health satisfaction<br>Extremely happy vs Moderately happy | · | ● | 0.56 | 0.65 | 0.77 | 0.90 | 0.41 | 0.51 | 0.63 |
| E11 · Health satisfaction<br>Very happy vs Moderately happy | · | ● | 1.22 | 0.95 | 0.74 | 0.58 | 0.41 | 0.52 | 0.66 |
| E11 · Health satisfaction<br>Moderately unhappy vs Moderately happy | · | ● | 0.98 | 1.15 | 1.35 | 1.58 | 1.90 | 1.68 | 1.48 |
| E11 · Health satisfaction<br>Very unhappy vs Moderately happy | · | ● | 0.85 | 1.18 | 1.63 | 2.25 | 2.03 | 1.82 | 1.63 |



**Supplementary Fig. S24. Behaviour–disease associations across SRH and HPG levels (continued, page 4 of 17).** Rows show additional behavioural contrasts using the same models and colour scales. Numbers give hazard ratios; dots in S/H identify Bonferroni-significant parent interactions and × denotes an unavailable estimate.

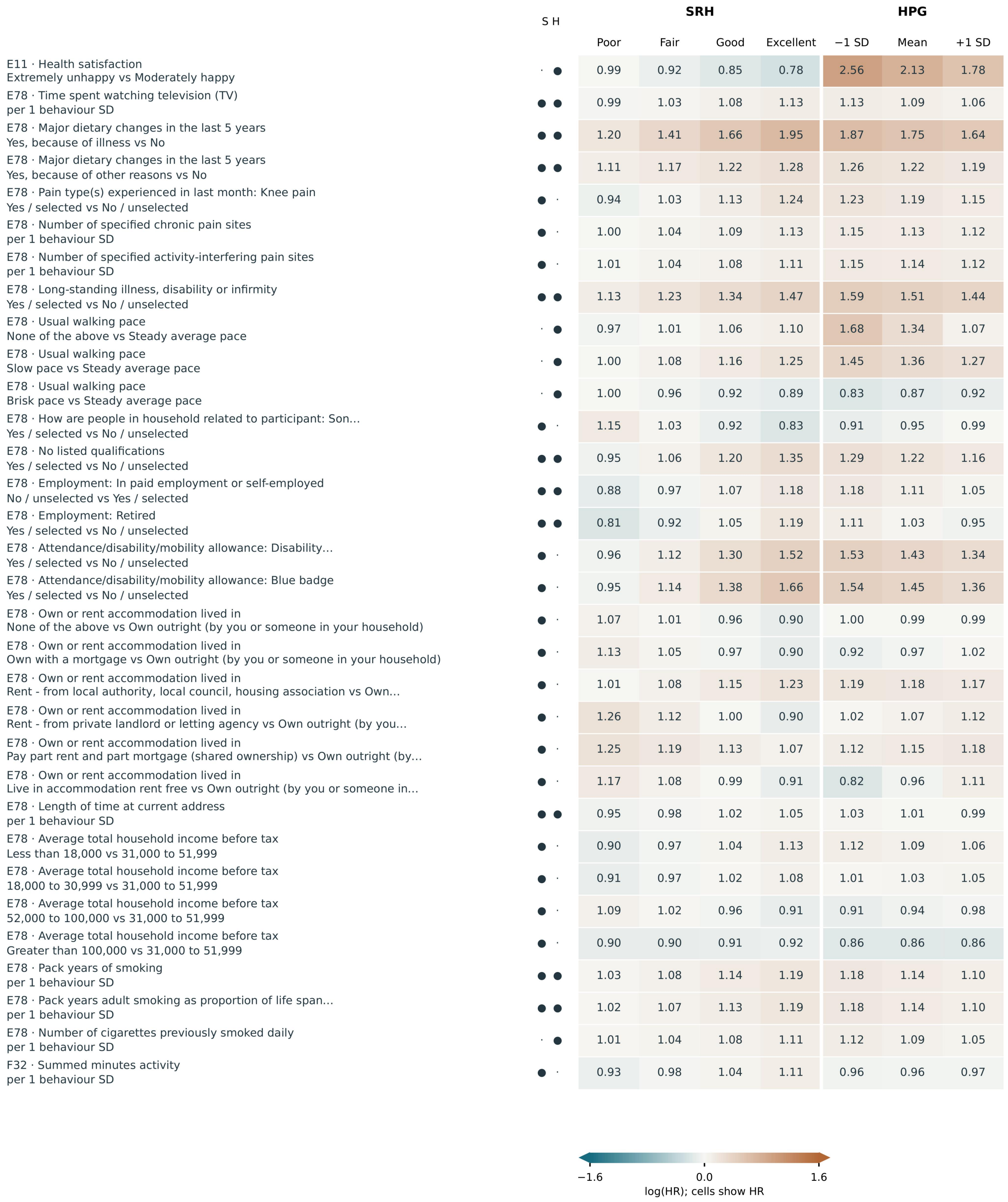

| | S | H | SRH | | | | HPG | | |
|---|---|---|---|---|---|---|---|---|---|
| | | | Poor | Fair | Good | Excellent | −1 SD | Mean | +1 SD |
| E11 · Health satisfaction<br>Extremely unhappy vs Moderately happy | · | ● | 0.99 | 0.92 | 0.85 | 0.78 | 2.56 | 2.13 | 1.78 |
| E78 · Time spent watching television (TV)<br>per 1 behaviour SD | ● | ● | 0.99 | 1.03 | 1.08 | 1.13 | 1.13 | 1.09 | 1.06 |
| E78 · Major dietary changes in the last 5 years<br>Yes, because of illness vs No | ● | ● | 1.20 | 1.41 | 1.66 | 1.95 | 1.87 | 1.75 | 1.64 |
| E78 · Major dietary changes in the last 5 years<br>Yes, because of other reasons vs No | ● | ● | 1.11 | 1.17 | 1.22 | 1.28 | 1.26 | 1.22 | 1.19 |
| E78 · Pain type(s) experienced in last month: Knee pain<br>Yes / selected vs No / unselected | ● | · | 0.94 | 1.03 | 1.13 | 1.24 | 1.23 | 1.19 | 1.15 |
| E78 · Number of specified chronic pain sites<br>per 1 behaviour SD | ● | · | 1.00 | 1.04 | 1.09 | 1.13 | 1.15 | 1.13 | 1.12 |
| E78 · Number of specified activity-interfering pain sites<br>per 1 behaviour SD | ● | · | 1.01 | 1.04 | 1.08 | 1.11 | 1.15 | 1.14 | 1.12 |
| E78 · Long-standing illness, disability or infirmity<br>Yes / selected vs No / unselected | ● | ● | 1.13 | 1.23 | 1.34 | 1.47 | 1.59 | 1.51 | 1.44 |
| E78 · Usual walking pace<br>None of the above vs Steady average pace | · | ● | 0.97 | 1.01 | 1.06 | 1.10 | 1.68 | 1.34 | 1.07 |
| E78 · Usual walking pace<br>Slow pace vs Steady average pace | · | ● | 1.00 | 1.08 | 1.16 | 1.25 | 1.45 | 1.36 | 1.27 |
| E78 · Usual walking pace<br>Brisk pace vs Steady average pace | · | ● | 1.00 | 0.96 | 0.92 | 0.89 | 0.83 | 0.87 | 0.92 |
| E78 · How are people in household related to participant: Son…<br>Yes / selected vs No / unselected | ● | · | 1.15 | 1.03 | 0.92 | 0.83 | 0.91 | 0.95 | 0.99 |
| E78 · No listed qualifications<br>Yes / selected vs No / unselected | ● | ● | 0.95 | 1.06 | 1.20 | 1.35 | 1.29 | 1.22 | 1.16 |
| E78 · Employment: In paid employment or self-employed<br>No / unselected vs Yes / selected | ● | ● | 0.88 | 0.97 | 1.07 | 1.18 | 1.18 | 1.11 | 1.05 |
| E78 · Employment: Retired<br>Yes / selected vs No / unselected | ● | ● | 0.81 | 0.92 | 1.05 | 1.19 | 1.11 | 1.03 | 0.95 |
| E78 · Attendance/disability/mobility allowance: Disability…<br>Yes / selected vs No / unselected | ● | · | 0.96 | 1.12 | 1.30 | 1.52 | 1.53 | 1.43 | 1.34 |
| E78 · Attendance/disability/mobility allowance: Blue badge<br>Yes / selected vs No / unselected | ● | · | 0.95 | 1.14 | 1.38 | 1.66 | 1.54 | 1.45 | 1.36 |
| E78 · Own or rent accommodation lived in<br>None of the above vs Own outright (by you or someone in your household) | ● | · | 1.07 | 1.01 | 0.96 | 0.90 | 1.00 | 0.99 | 0.99 |
| E78 · Own or rent accommodation lived in<br>Own with a mortgage vs Own outright (by you or someone in your household) | ● | · | 1.13 | 1.05 | 0.97 | 0.90 | 0.92 | 0.97 | 1.02 |
| E78 · Own or rent accommodation lived in<br>Rent - from local authority, local council, housing association vs Own… | ● | · | 1.01 | 1.08 | 1.15 | 1.23 | 1.19 | 1.18 | 1.17 |
| E78 · Own or rent accommodation lived in<br>Rent - from private landlord or letting agency vs Own outright (by you… | ● | · | 1.26 | 1.12 | 1.00 | 0.90 | 1.02 | 1.07 | 1.12 |
| E78 · Own or rent accommodation lived in<br>Pay part rent and part mortgage (shared ownership) vs Own outright (by… | ● | · | 1.25 | 1.19 | 1.13 | 1.07 | 1.12 | 1.15 | 1.18 |
| E78 · Own or rent accommodation lived in<br>Live in accommodation rent free vs Own outright (by you or someone in… | ● | · | 1.17 | 1.08 | 0.99 | 0.91 | 0.82 | 0.96 | 1.11 |
| E78 · Length of time at current address<br>per 1 behaviour SD | ● | ● | 0.95 | 0.98 | 1.02 | 1.05 | 1.03 | 1.01 | 0.99 |
| E78 · Average total household income before tax<br>Less than 18,000 vs 31,000 to 51,999 | ● | · | 0.90 | 0.97 | 1.04 | 1.13 | 1.12 | 1.09 | 1.06 |
| E78 · Average total household income before tax<br>18,000 to 30,999 vs 31,000 to 51,999 | ● | · | 0.91 | 0.97 | 1.02 | 1.08 | 1.01 | 1.03 | 1.05 |
| E78 · Average total household income before tax<br>52,000 to 100,000 vs 31,000 to 51,999 | ● | · | 1.09 | 1.02 | 0.96 | 0.91 | 0.91 | 0.94 | 0.98 |
| E78 · Average total household income before tax<br>Greater than 100,000 vs 31,000 to 51,999 | ● | · | 0.90 | 0.90 | 0.91 | 0.92 | 0.86 | 0.86 | 0.86 |
| E78 · Pack years of smoking<br>per 1 behaviour SD | ● | ● | 1.03 | 1.08 | 1.14 | 1.19 | 1.18 | 1.14 | 1.10 |
| E78 · Pack years adult smoking as proportion of life span…<br>per 1 behaviour SD | ● | ● | 1.02 | 1.07 | 1.13 | 1.19 | 1.18 | 1.14 | 1.10 |
| E78 · Number of cigarettes previously smoked daily<br>per 1 behaviour SD | · | ● | 1.01 | 1.04 | 1.08 | 1.11 | 1.12 | 1.09 | 1.05 |
| F32 · Summed minutes activity<br>per 1 behaviour SD | ● | · | 0.93 | 0.98 | 1.04 | 1.11 | 0.96 | 0.96 | 0.97 |

−1.6 0.0 1.6
log(HR); cells show HR

**Supplementary Fig. S24. Behaviour–disease associations across SRH and HPG levels (continued, page 5 of 17).** Rows show additional behavioural contrasts using the same models and colour scales. Numbers give hazard ratios; dots in S/H identify Bonferroni-significant parent interactions and × denotes an unavailable estimate.

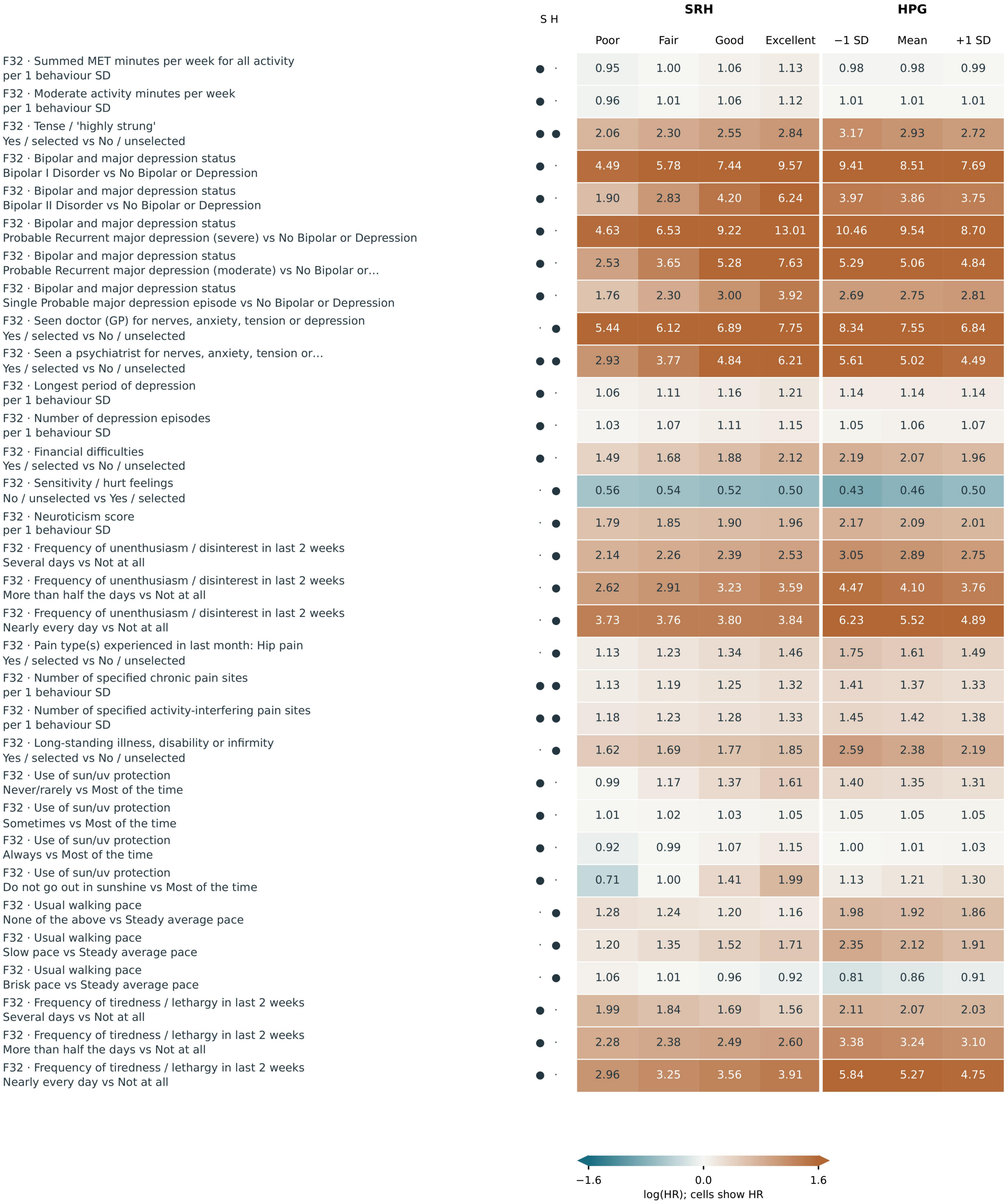

| | S | H | SRH | | | | HPG | | |
|---|---|---|---|---|---|---|---|---|---|
| | | | Poor | Fair | Good | Excellent | −1 SD | Mean | +1 SD |
| F32 · Summed MET minutes per week for all activity<br>per 1 behaviour SD | ● | · | 0.95 | 1.00 | 1.06 | 1.13 | 0.98 | 0.98 | 0.99 |
| F32 · Moderate activity minutes per week<br>per 1 behaviour SD | ● | · | 0.96 | 1.01 | 1.06 | 1.12 | 1.01 | 1.01 | 1.01 |
| F32 · Tense / 'highly strung'<br>Yes / selected vs No / unselected | ● | ● | 2.06 | 2.30 | 2.55 | 2.84 | 3.17 | 2.93 | 2.72 |
| F32 · Bipolar and major depression status<br>Bipolar I Disorder vs No Bipolar or Depression | ● | · | 4.49 | 5.78 | 7.44 | 9.57 | 9.41 | 8.51 | 7.69 |
| F32 · Bipolar and major depression status<br>Bipolar II Disorder vs No Bipolar or Depression | ● | · | 1.90 | 2.83 | 4.20 | 6.24 | 3.97 | 3.86 | 3.75 |
| F32 · Bipolar and major depression status<br>Probable Recurrent major depression (severe) vs No Bipolar or Depression | ● | · | 4.63 | 6.53 | 9.22 | 13.01 | 10.46 | 9.54 | 8.70 |
| F32 · Bipolar and major depression status<br>Probable Recurrent major depression (moderate) vs No Bipolar or… | ● | · | 2.53 | 3.65 | 5.28 | 7.63 | 5.29 | 5.06 | 4.84 |
| F32 · Bipolar and major depression status<br>Single Probable major depression episode vs No Bipolar or Depression | ● | · | 1.76 | 2.30 | 3.00 | 3.92 | 2.69 | 2.75 | 2.81 |
| F32 · Seen doctor (GP) for nerves, anxiety, tension or depression<br>Yes / selected vs No / unselected | · | ● | 5.44 | 6.12 | 6.89 | 7.75 | 8.34 | 7.55 | 6.84 |
| F32 · Seen a psychiatrist for nerves, anxiety, tension or…<br>Yes / selected vs No / unselected | ● | ● | 2.93 | 3.77 | 4.84 | 6.21 | 5.61 | 5.02 | 4.49 |
| F32 · Longest period of depression<br>per 1 behaviour SD | ● | · | 1.06 | 1.11 | 1.16 | 1.21 | 1.14 | 1.14 | 1.14 |
| F32 · Number of depression episodes<br>per 1 behaviour SD | ● | · | 1.03 | 1.07 | 1.11 | 1.15 | 1.05 | 1.06 | 1.07 |
| F32 · Financial difficulties<br>Yes / selected vs No / unselected | ● | · | 1.49 | 1.68 | 1.88 | 2.12 | 2.19 | 2.07 | 1.96 |
| F32 · Sensitivity / hurt feelings<br>No / unselected vs Yes / selected | · | ● | 0.56 | 0.54 | 0.52 | 0.50 | 0.43 | 0.46 | 0.50 |
| F32 · Neuroticism score<br>per 1 behaviour SD | · | ● | 1.79 | 1.85 | 1.90 | 1.96 | 2.17 | 2.09 | 2.01 |
| F32 · Frequency of unenthusiasm / disinterest in last 2 weeks<br>Several days vs Not at all | · | ● | 2.14 | 2.26 | 2.39 | 2.53 | 3.05 | 2.89 | 2.75 |
| F32 · Frequency of unenthusiasm / disinterest in last 2 weeks<br>More than half the days vs Not at all | · | ● | 2.62 | 2.91 | 3.23 | 3.59 | 4.47 | 4.10 | 3.76 |
| F32 · Frequency of unenthusiasm / disinterest in last 2 weeks<br>Nearly every day vs Not at all | · | ● | 3.73 | 3.76 | 3.80 | 3.84 | 6.23 | 5.52 | 4.89 |
| F32 · Pain type(s) experienced in last month: Hip pain<br>Yes / selected vs No / unselected | · | ● | 1.13 | 1.23 | 1.34 | 1.46 | 1.75 | 1.61 | 1.49 |
| F32 · Number of specified chronic pain sites<br>per 1 behaviour SD | ● | ● | 1.13 | 1.19 | 1.25 | 1.32 | 1.41 | 1.37 | 1.33 |
| F32 · Number of specified activity-interfering pain sites<br>per 1 behaviour SD | ● | ● | 1.18 | 1.23 | 1.28 | 1.33 | 1.45 | 1.42 | 1.38 |
| F32 · Long-standing illness, disability or infirmity<br>Yes / selected vs No / unselected | · | ● | 1.62 | 1.69 | 1.77 | 1.85 | 2.59 | 2.38 | 2.19 |
| F32 · Use of sun/uv protection<br>Never/rarely vs Most of the time | ● | · | 0.99 | 1.17 | 1.37 | 1.61 | 1.40 | 1.35 | 1.31 |
| F32 · Use of sun/uv protection<br>Sometimes vs Most of the time | ● | · | 1.01 | 1.02 | 1.03 | 1.05 | 1.05 | 1.05 | 1.05 |
| F32 · Use of sun/uv protection<br>Always vs Most of the time | ● | · | 0.92 | 0.99 | 1.07 | 1.15 | 1.00 | 1.01 | 1.03 |
| F32 · Use of sun/uv protection<br>Do not go out in sunshine vs Most of the time | ● | · | 0.71 | 1.00 | 1.41 | 1.99 | 1.13 | 1.21 | 1.30 |
| F32 · Usual walking pace<br>None of the above vs Steady average pace | · | ● | 1.28 | 1.24 | 1.20 | 1.16 | 1.98 | 1.92 | 1.86 |
| F32 · Usual walking pace<br>Slow pace vs Steady average pace | · | ● | 1.20 | 1.35 | 1.52 | 1.71 | 2.35 | 2.12 | 1.91 |
| F32 · Usual walking pace<br>Brisk pace vs Steady average pace | · | ● | 1.06 | 1.01 | 0.96 | 0.92 | 0.81 | 0.86 | 0.91 |
| F32 · Frequency of tiredness / lethargy in last 2 weeks<br>Several days vs Not at all | ● | · | 1.99 | 1.84 | 1.69 | 1.56 | 2.11 | 2.07 | 2.03 |
| F32 · Frequency of tiredness / lethargy in last 2 weeks<br>More than half the days vs Not at all | ● | · | 2.28 | 2.38 | 2.49 | 2.60 | 3.38 | 3.24 | 3.10 |
| F32 · Frequency of tiredness / lethargy in last 2 weeks<br>Nearly every day vs Not at all | ● | · | 2.96 | 3.25 | 3.56 | 3.91 | 5.84 | 5.27 | 4.75 |



**Supplementary Fig. S24. Behaviour–disease associations across SRH and HPG levels (continued, page 6 of 17).** Rows show additional behavioural contrasts using the same models and colour scales. Numbers give hazard ratios; dots in S/H identify Bonferroni-significant parent interactions and × denotes an unavailable estimate.

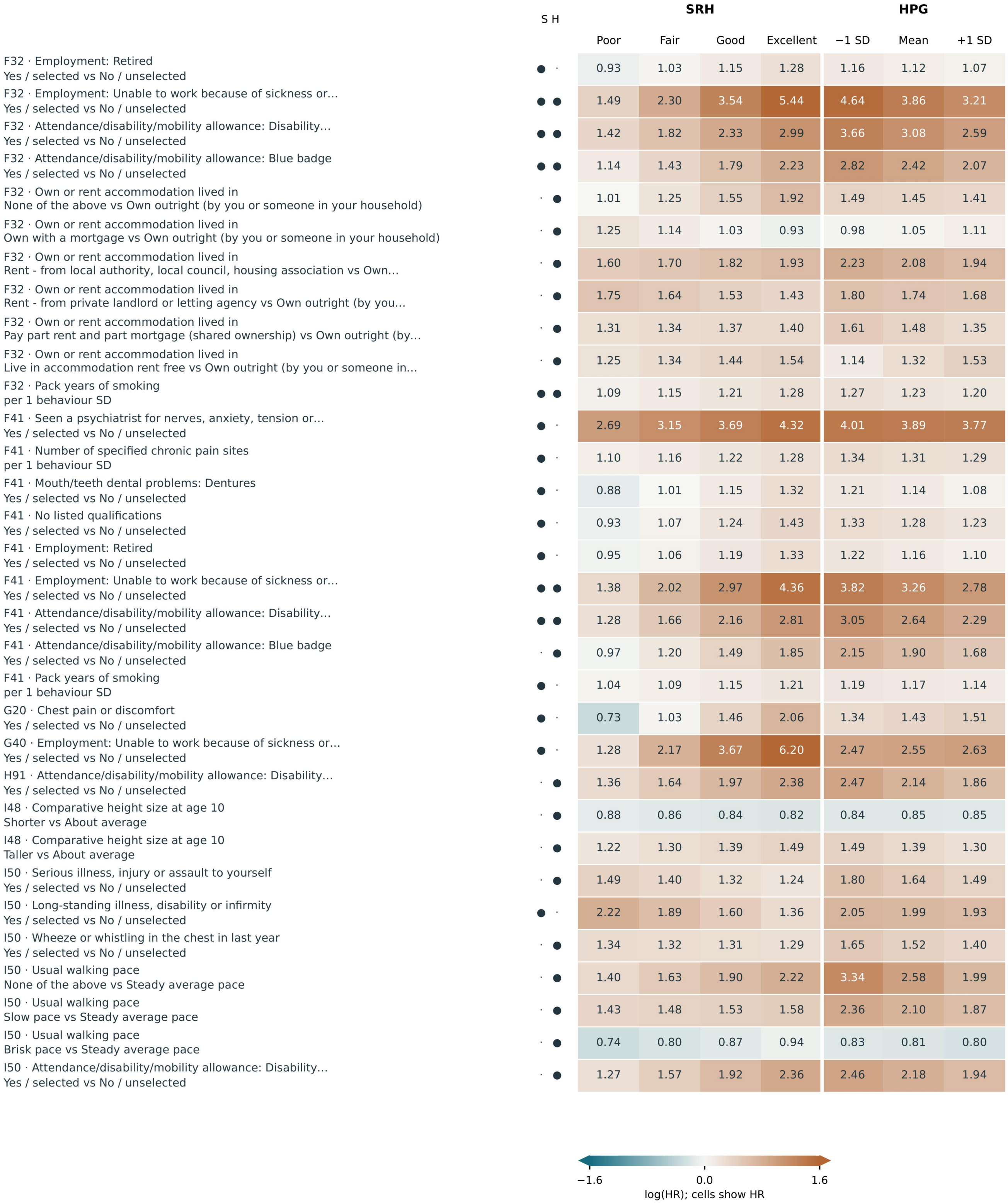

| | S | H | SRH | | | | HPG | | |
|---|---|---|---|---|---|---|---|---|---|
| | | | Poor | Fair | Good | Excellent | −1 SD | Mean | +1 SD |
| F32 · Employment: Retired<br>Yes / selected vs No / unselected | ● | · | 0.93 | 1.03 | 1.15 | 1.28 | 1.16 | 1.12 | 1.07 |
| F32 · Employment: Unable to work because of sickness or…<br>Yes / selected vs No / unselected | ● | ● | 1.49 | 2.30 | 3.54 | 5.44 | 4.64 | 3.86 | 3.21 |
| F32 · Attendance/disability/mobility allowance: Disability…<br>Yes / selected vs No / unselected | ● | ● | 1.42 | 1.82 | 2.33 | 2.99 | 3.66 | 3.08 | 2.59 |
| F32 · Attendance/disability/mobility allowance: Blue badge<br>Yes / selected vs No / unselected | ● | ● | 1.14 | 1.43 | 1.79 | 2.23 | 2.82 | 2.42 | 2.07 |
| F32 · Own or rent accommodation lived in<br>None of the above vs Own outright (by you or someone in your household) | · | ● | 1.01 | 1.25 | 1.55 | 1.92 | 1.49 | 1.45 | 1.41 |
| F32 · Own or rent accommodation lived in<br>Own with a mortgage vs Own outright (by you or someone in your household) | · | ● | 1.25 | 1.14 | 1.03 | 0.93 | 0.98 | 1.05 | 1.11 |
| F32 · Own or rent accommodation lived in<br>Rent - from local authority, local council, housing association vs Own… | · | ● | 1.60 | 1.70 | 1.82 | 1.93 | 2.23 | 2.08 | 1.94 |
| F32 · Own or rent accommodation lived in<br>Rent - from private landlord or letting agency vs Own outright (by you… | · | ● | 1.75 | 1.64 | 1.53 | 1.43 | 1.80 | 1.74 | 1.68 |
| F32 · Own or rent accommodation lived in<br>Pay part rent and part mortgage (shared ownership) vs Own outright (by… | · | ● | 1.31 | 1.34 | 1.37 | 1.40 | 1.61 | 1.48 | 1.35 |
| F32 · Own or rent accommodation lived in<br>Live in accommodation rent free vs Own outright (by you or someone in… | · | ● | 1.25 | 1.34 | 1.44 | 1.54 | 1.14 | 1.32 | 1.53 |
| F32 · Pack years of smoking<br>per 1 behaviour SD | ● | ● | 1.09 | 1.15 | 1.21 | 1.28 | 1.27 | 1.23 | 1.20 |
| F41 · Seen a psychiatrist for nerves, anxiety, tension or…<br>Yes / selected vs No / unselected | ● | · | 2.69 | 3.15 | 3.69 | 4.32 | 4.01 | 3.89 | 3.77 |
| F41 · Number of specified chronic pain sites<br>per 1 behaviour SD | ● | · | 1.10 | 1.16 | 1.22 | 1.28 | 1.34 | 1.31 | 1.29 |
| F41 · Mouth/teeth dental problems: Dentures<br>Yes / selected vs No / unselected | ● | · | 0.88 | 1.01 | 1.15 | 1.32 | 1.21 | 1.14 | 1.08 |
| F41 · No listed qualifications<br>Yes / selected vs No / unselected | ● | · | 0.93 | 1.07 | 1.24 | 1.43 | 1.33 | 1.28 | 1.23 |
| F41 · Employment: Retired<br>Yes / selected vs No / unselected | ● | · | 0.95 | 1.06 | 1.19 | 1.33 | 1.22 | 1.16 | 1.10 |
| F41 · Employment: Unable to work because of sickness or…<br>Yes / selected vs No / unselected | ● | ● | 1.38 | 2.02 | 2.97 | 4.36 | 3.82 | 3.26 | 2.78 |
| F41 · Attendance/disability/mobility allowance: Disability…<br>Yes / selected vs No / unselected | ● | ● | 1.28 | 1.66 | 2.16 | 2.81 | 3.05 | 2.64 | 2.29 |
| F41 · Attendance/disability/mobility allowance: Blue badge<br>Yes / selected vs No / unselected | · | ● | 0.97 | 1.20 | 1.49 | 1.85 | 2.15 | 1.90 | 1.68 |
| F41 · Pack years of smoking<br>per 1 behaviour SD | ● | · | 1.04 | 1.09 | 1.15 | 1.21 | 1.19 | 1.17 | 1.14 |
| G20 · Chest pain or discomfort<br>Yes / selected vs No / unselected | ● | · | 0.73 | 1.03 | 1.46 | 2.06 | 1.34 | 1.43 | 1.51 |
| G40 · Employment: Unable to work because of sickness or…<br>Yes / selected vs No / unselected | ● | · | 1.28 | 2.17 | 3.67 | 6.20 | 2.47 | 2.55 | 2.63 |
| H91 · Attendance/disability/mobility allowance: Disability…<br>Yes / selected vs No / unselected | · | ● | 1.36 | 1.64 | 1.97 | 2.38 | 2.47 | 2.14 | 1.86 |
| I48 · Comparative height size at age 10<br>Shorter vs About average | · | ● | 0.88 | 0.86 | 0.84 | 0.82 | 0.84 | 0.85 | 0.85 |
| I48 · Comparative height size at age 10<br>Taller vs About average | · | ● | 1.22 | 1.30 | 1.39 | 1.49 | 1.49 | 1.39 | 1.30 |
| I50 · Serious illness, injury or assault to yourself<br>Yes / selected vs No / unselected | · | ● | 1.49 | 1.40 | 1.32 | 1.24 | 1.80 | 1.64 | 1.49 |
| I50 · Long-standing illness, disability or infirmity<br>Yes / selected vs No / unselected | ● | · | 2.22 | 1.89 | 1.60 | 1.36 | 2.05 | 1.99 | 1.93 |
| I50 · Wheeze or whistling in the chest in last year<br>Yes / selected vs No / unselected | · | ● | 1.34 | 1.32 | 1.31 | 1.29 | 1.65 | 1.52 | 1.40 |
| I50 · Usual walking pace<br>None of the above vs Steady average pace | · | ● | 1.40 | 1.63 | 1.90 | 2.22 | 3.34 | 2.58 | 1.99 |
| I50 · Usual walking pace<br>Slow pace vs Steady average pace | · | ● | 1.43 | 1.48 | 1.53 | 1.58 | 2.36 | 2.10 | 1.87 |
| I50 · Usual walking pace<br>Brisk pace vs Steady average pace | · | ● | 0.74 | 0.80 | 0.87 | 0.94 | 0.83 | 0.81 | 0.80 |
| I50 · Attendance/disability/mobility allowance: Disability…<br>Yes / selected vs No / unselected | · | ● | 1.27 | 1.57 | 1.92 | 2.36 | 2.46 | 2.18 | 1.94 |



**Supplementary Fig. S24. Behaviour–disease associations across SRH and HPG levels (continued, page 7 of 17).** Rows show additional behavioural contrasts using the same models and colour scales. Numbers give hazard ratios; dots in S/H identify Bonferroni-significant parent interactions and × denotes an unavailable estimate.

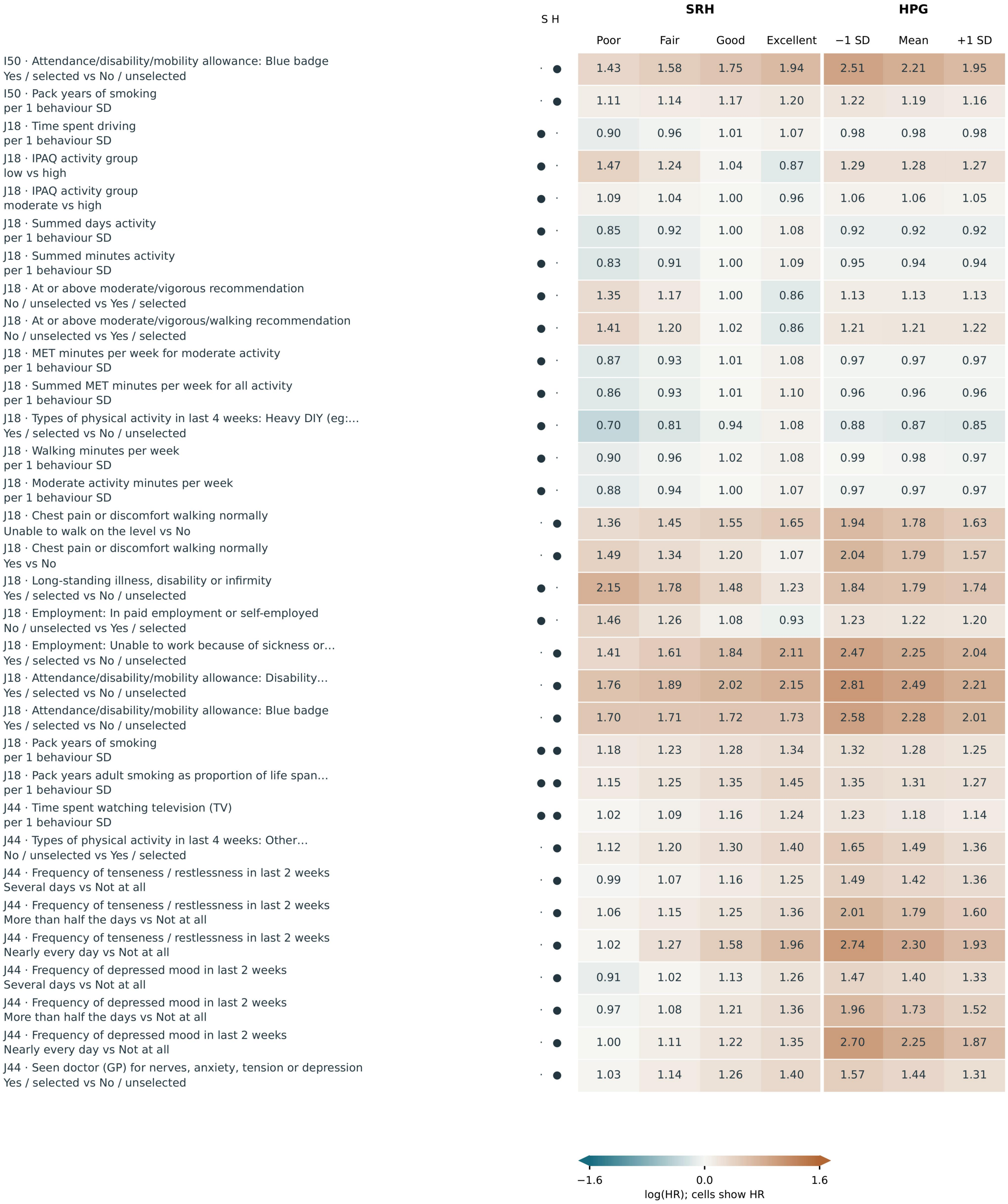

| | S | H | SRH | | | | HPG | | |
|---|---|---|---|---|---|---|---|---|---|
| | | | Poor | Fair | Good | Excellent | −1 SD | Mean | +1 SD |
| I50 · Attendance/disability/mobility allowance: Blue badge<br>Yes / selected vs No / unselected | · | ● | 1.43 | 1.58 | 1.75 | 1.94 | 2.51 | 2.21 | 1.95 |
| I50 · Pack years of smoking<br>per 1 behaviour SD | · | ● | 1.11 | 1.14 | 1.17 | 1.20 | 1.22 | 1.19 | 1.16 |
| J18 · Time spent driving<br>per 1 behaviour SD | ● | · | 0.90 | 0.96 | 1.01 | 1.07 | 0.98 | 0.98 | 0.98 |
| J18 · IPAQ activity group<br>low vs high | ● | · | 1.47 | 1.24 | 1.04 | 0.87 | 1.29 | 1.28 | 1.27 |
| J18 · IPAQ activity group<br>moderate vs high | ● | · | 1.09 | 1.04 | 1.00 | 0.96 | 1.06 | 1.06 | 1.05 |
| J18 · Summed days activity<br>per 1 behaviour SD | ● | · | 0.85 | 0.92 | 1.00 | 1.08 | 0.92 | 0.92 | 0.92 |
| J18 · Summed minutes activity<br>per 1 behaviour SD | ● | · | 0.83 | 0.91 | 1.00 | 1.09 | 0.95 | 0.94 | 0.94 |
| J18 · At or above moderate/vigorous recommendation<br>No / unselected vs Yes / selected | ● | · | 1.35 | 1.17 | 1.00 | 0.86 | 1.13 | 1.13 | 1.13 |
| J18 · At or above moderate/vigorous/walking recommendation<br>No / unselected vs Yes / selected | ● | · | 1.41 | 1.20 | 1.02 | 0.86 | 1.21 | 1.21 | 1.22 |
| J18 · MET minutes per week for moderate activity<br>per 1 behaviour SD | ● | · | 0.87 | 0.93 | 1.01 | 1.08 | 0.97 | 0.97 | 0.97 |
| J18 · Summed MET minutes per week for all activity<br>per 1 behaviour SD | ● | · | 0.86 | 0.93 | 1.01 | 1.10 | 0.96 | 0.96 | 0.96 |
| J18 · Types of physical activity in last 4 weeks: Heavy DIY (eg:…<br>Yes / selected vs No / unselected | ● | · | 0.70 | 0.81 | 0.94 | 1.08 | 0.88 | 0.87 | 0.85 |
| J18 · Walking minutes per week<br>per 1 behaviour SD | ● | · | 0.90 | 0.96 | 1.02 | 1.08 | 0.99 | 0.98 | 0.97 |
| J18 · Moderate activity minutes per week<br>per 1 behaviour SD | ● | · | 0.88 | 0.94 | 1.00 | 1.07 | 0.97 | 0.97 | 0.97 |
| J18 · Chest pain or discomfort walking normally<br>Unable to walk on the level vs No | · | ● | 1.36 | 1.45 | 1.55 | 1.65 | 1.94 | 1.78 | 1.63 |
| J18 · Chest pain or discomfort walking normally<br>Yes vs No | · | ● | 1.49 | 1.34 | 1.20 | 1.07 | 2.04 | 1.79 | 1.57 |
| J18 · Long-standing illness, disability or infirmity<br>Yes / selected vs No / unselected | ● | · | 2.15 | 1.78 | 1.48 | 1.23 | 1.84 | 1.79 | 1.74 |
| J18 · Employment: In paid employment or self-employed<br>No / unselected vs Yes / selected | ● | · | 1.46 | 1.26 | 1.08 | 0.93 | 1.23 | 1.22 | 1.20 |
| J18 · Employment: Unable to work because of sickness or…<br>Yes / selected vs No / unselected | · | ● | 1.41 | 1.61 | 1.84 | 2.11 | 2.47 | 2.25 | 2.04 |
| J18 · Attendance/disability/mobility allowance: Disability…<br>Yes / selected vs No / unselected | · | ● | 1.76 | 1.89 | 2.02 | 2.15 | 2.81 | 2.49 | 2.21 |
| J18 · Attendance/disability/mobility allowance: Blue badge<br>Yes / selected vs No / unselected | · | ● | 1.70 | 1.71 | 1.72 | 1.73 | 2.58 | 2.28 | 2.01 |
| J18 · Pack years of smoking<br>per 1 behaviour SD | ● | ● | 1.18 | 1.23 | 1.28 | 1.34 | 1.32 | 1.28 | 1.25 |
| J18 · Pack years adult smoking as proportion of life span…<br>per 1 behaviour SD | ● | ● | 1.15 | 1.25 | 1.35 | 1.45 | 1.35 | 1.31 | 1.27 |
| J44 · Time spent watching television (TV)<br>per 1 behaviour SD | ● | ● | 1.02 | 1.09 | 1.16 | 1.24 | 1.23 | 1.18 | 1.14 |
| J44 · Types of physical activity in last 4 weeks: Other…<br>No / unselected vs Yes / selected | · | ● | 1.12 | 1.20 | 1.30 | 1.40 | 1.65 | 1.49 | 1.36 |
| J44 · Frequency of tenseness / restlessness in last 2 weeks<br>Several days vs Not at all | · | ● | 0.99 | 1.07 | 1.16 | 1.25 | 1.49 | 1.42 | 1.36 |
| J44 · Frequency of tenseness / restlessness in last 2 weeks<br>More than half the days vs Not at all | · | ● | 1.06 | 1.15 | 1.25 | 1.36 | 2.01 | 1.79 | 1.60 |
| J44 · Frequency of tenseness / restlessness in last 2 weeks<br>Nearly every day vs Not at all | · | ● | 1.02 | 1.27 | 1.58 | 1.96 | 2.74 | 2.30 | 1.93 |
| J44 · Frequency of depressed mood in last 2 weeks<br>Several days vs Not at all | · | ● | 0.91 | 1.02 | 1.13 | 1.26 | 1.47 | 1.40 | 1.33 |
| J44 · Frequency of depressed mood in last 2 weeks<br>More than half the days vs Not at all | · | ● | 0.97 | 1.08 | 1.21 | 1.36 | 1.96 | 1.73 | 1.52 |
| J44 · Frequency of depressed mood in last 2 weeks<br>Nearly every day vs Not at all | · | ● | 1.00 | 1.11 | 1.22 | 1.35 | 2.70 | 2.25 | 1.87 |
| J44 · Seen doctor (GP) for nerves, anxiety, tension or depression<br>Yes / selected vs No / unselected | · | ● | 1.03 | 1.14 | 1.26 | 1.40 | 1.57 | 1.44 | 1.31 |



**Supplementary Fig. S24. Behaviour–disease associations across SRH and HPG levels (continued, page 8 of 17).** Rows show additional behavioural contrasts using the same models and colour scales. Numbers give hazard ratios; dots in S/H identify Bonferroni-significant parent interactions and × denotes an unavailable estimate.

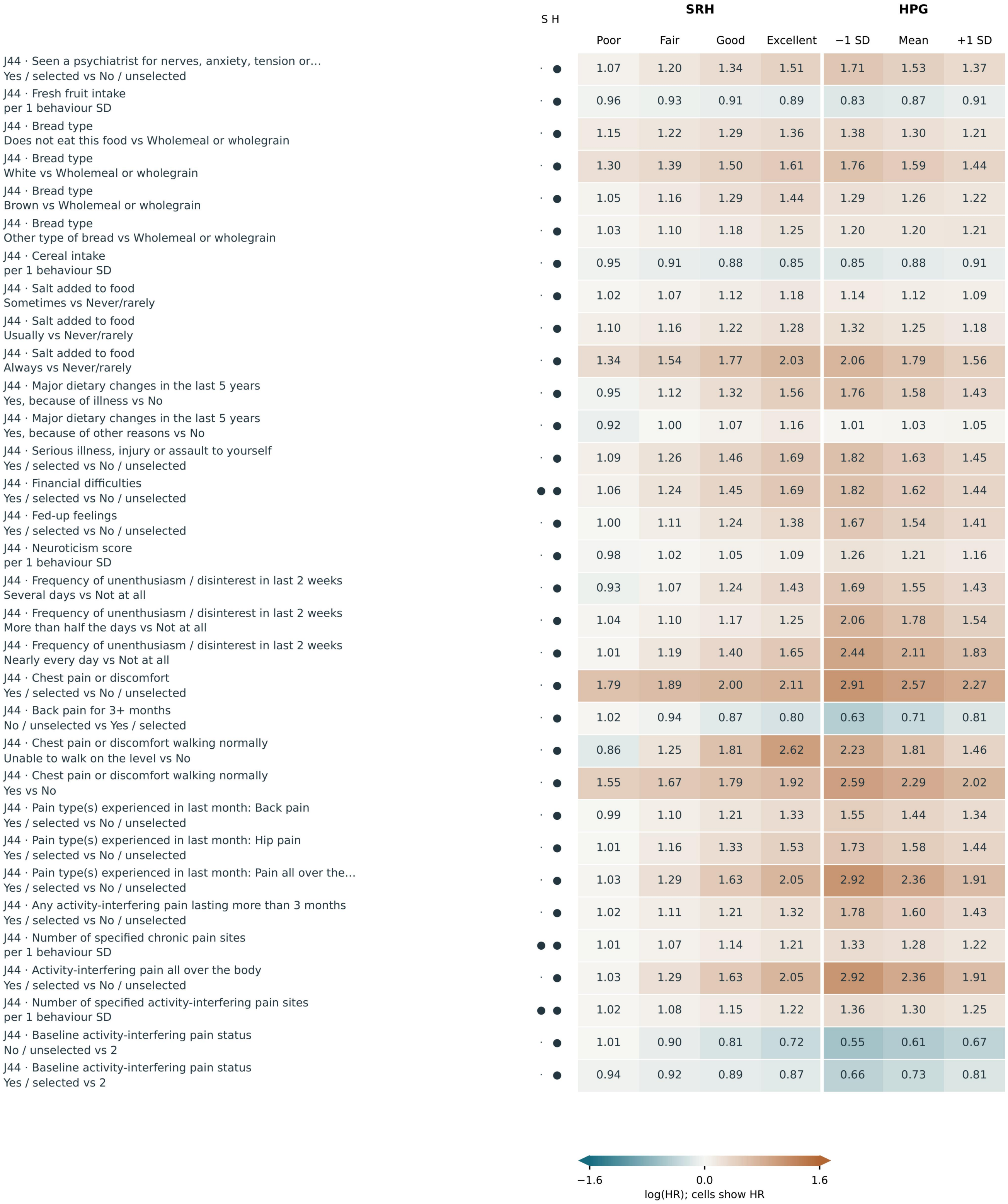



| | S | H | SRH | | | | HPG | | |
|---|---|---|---|---|---|---|---|---|---|
| | | | Poor | Fair | Good | Excellent | −1 SD | Mean | +1 SD |
| J44 · Seen a psychiatrist for nerves, anxiety, tension or…<br>Yes / selected vs No / unselected | · | ● | 1.07 | 1.20 | 1.34 | 1.51 | 1.71 | 1.53 | 1.37 |
| J44 · Fresh fruit intake<br>per 1 behaviour SD | · | ● | 0.96 | 0.93 | 0.91 | 0.89 | 0.83 | 0.87 | 0.91 |
| J44 · Bread type<br>Does not eat this food vs Wholemeal or wholegrain | · | ● | 1.15 | 1.22 | 1.29 | 1.36 | 1.38 | 1.30 | 1.21 |
| J44 · Bread type<br>White vs Wholemeal or wholegrain | · | ● | 1.30 | 1.39 | 1.50 | 1.61 | 1.76 | 1.59 | 1.44 |
| J44 · Bread type<br>Brown vs Wholemeal or wholegrain | · | ● | 1.05 | 1.16 | 1.29 | 1.44 | 1.29 | 1.26 | 1.22 |
| J44 · Bread type<br>Other type of bread vs Wholemeal or wholegrain | · | ● | 1.03 | 1.10 | 1.18 | 1.25 | 1.20 | 1.20 | 1.21 |
| J44 · Cereal intake<br>per 1 behaviour SD | · | ● | 0.95 | 0.91 | 0.88 | 0.85 | 0.85 | 0.88 | 0.91 |
| J44 · Salt added to food<br>Sometimes vs Never/rarely | · | ● | 1.02 | 1.07 | 1.12 | 1.18 | 1.14 | 1.12 | 1.09 |
| J44 · Salt added to food<br>Usually vs Never/rarely | · | ● | 1.10 | 1.16 | 1.22 | 1.28 | 1.32 | 1.25 | 1.18 |
| J44 · Salt added to food<br>Always vs Never/rarely | · | ● | 1.34 | 1.54 | 1.77 | 2.03 | 2.06 | 1.79 | 1.56 |
| J44 · Major dietary changes in the last 5 years<br>Yes, because of illness vs No | · | ● | 0.95 | 1.12 | 1.32 | 1.56 | 1.76 | 1.58 | 1.43 |
| J44 · Major dietary changes in the last 5 years<br>Yes, because of other reasons vs No | · | ● | 0.92 | 1.00 | 1.07 | 1.16 | 1.01 | 1.03 | 1.05 |
| J44 · Serious illness, injury or assault to yourself<br>Yes / selected vs No / unselected | · | ● | 1.09 | 1.26 | 1.46 | 1.69 | 1.82 | 1.63 | 1.45 |
| J44 · Financial difficulties<br>Yes / selected vs No / unselected | ● | ● | 1.06 | 1.24 | 1.45 | 1.69 | 1.82 | 1.62 | 1.44 |
| J44 · Fed-up feelings<br>Yes / selected vs No / unselected | · | ● | 1.00 | 1.11 | 1.24 | 1.38 | 1.67 | 1.54 | 1.41 |
| J44 · Neuroticism score<br>per 1 behaviour SD | · | ● | 0.98 | 1.02 | 1.05 | 1.09 | 1.26 | 1.21 | 1.16 |
| J44 · Frequency of unenthusiasm / disinterest in last 2 weeks<br>Several days vs Not at all | · | ● | 0.93 | 1.07 | 1.24 | 1.43 | 1.69 | 1.55 | 1.43 |
| J44 · Frequency of unenthusiasm / disinterest in last 2 weeks<br>More than half the days vs Not at all | · | ● | 1.04 | 1.10 | 1.17 | 1.25 | 2.06 | 1.78 | 1.54 |
| J44 · Frequency of unenthusiasm / disinterest in last 2 weeks<br>Nearly every day vs Not at all | · | ● | 1.01 | 1.19 | 1.40 | 1.65 | 2.44 | 2.11 | 1.83 |
| J44 · Chest pain or discomfort<br>Yes / selected vs No / unselected | · | ● | 1.79 | 1.89 | 2.00 | 2.11 | 2.91 | 2.57 | 2.27 |
| J44 · Back pain for 3+ months<br>No / unselected vs Yes / selected | · | ● | 1.02 | 0.94 | 0.87 | 0.80 | 0.63 | 0.71 | 0.81 |
| J44 · Chest pain or discomfort walking normally<br>Unable to walk on the level vs No | · | ● | 0.86 | 1.25 | 1.81 | 2.62 | 2.23 | 1.81 | 1.46 |
| J44 · Chest pain or discomfort walking normally<br>Yes vs No | · | ● | 1.55 | 1.67 | 1.79 | 1.92 | 2.59 | 2.29 | 2.02 |
| J44 · Pain type(s) experienced in last month: Back pain<br>Yes / selected vs No / unselected | · | ● | 0.99 | 1.10 | 1.21 | 1.33 | 1.55 | 1.44 | 1.34 |
| J44 · Pain type(s) experienced in last month: Hip pain<br>Yes / selected vs No / unselected | · | ● | 1.01 | 1.16 | 1.33 | 1.53 | 1.73 | 1.58 | 1.44 |
| J44 · Pain type(s) experienced in last month: Pain all over the…<br>Yes / selected vs No / unselected | · | ● | 1.03 | 1.29 | 1.63 | 2.05 | 2.92 | 2.36 | 1.91 |
| J44 · Any activity-interfering pain lasting more than 3 months<br>Yes / selected vs No / unselected | · | ● | 1.02 | 1.11 | 1.21 | 1.32 | 1.78 | 1.60 | 1.43 |
| J44 · Number of specified chronic pain sites<br>per 1 behaviour SD | ● | ● | 1.01 | 1.07 | 1.14 | 1.21 | 1.33 | 1.28 | 1.22 |
| J44 · Activity-interfering pain all over the body<br>Yes / selected vs No / unselected | · | ● | 1.03 | 1.29 | 1.63 | 2.05 | 2.92 | 2.36 | 1.91 |
| J44 · Number of specified activity-interfering pain sites<br>per 1 behaviour SD | ● | ● | 1.02 | 1.08 | 1.15 | 1.22 | 1.36 | 1.30 | 1.25 |
| J44 · Baseline activity-interfering pain status<br>No / unselected vs 2 | · | ● | 1.01 | 0.90 | 0.81 | 0.72 | 0.55 | 0.61 | 0.67 |
| J44 · Baseline activity-interfering pain status<br>Yes / selected vs 2 | · | ● | 0.94 | 0.92 | 0.89 | 0.87 | 0.66 | 0.73 | 0.81 |

**Supplementary Fig. S24. Behaviour–disease associations across SRH and HPG levels (continued, page 9 of 17).** Rows show additional behavioural contrasts using the same models and colour scales. Numbers give hazard ratios; dots in S/H identify Bonferroni-significant parent interactions and × denotes an unavailable estimate.

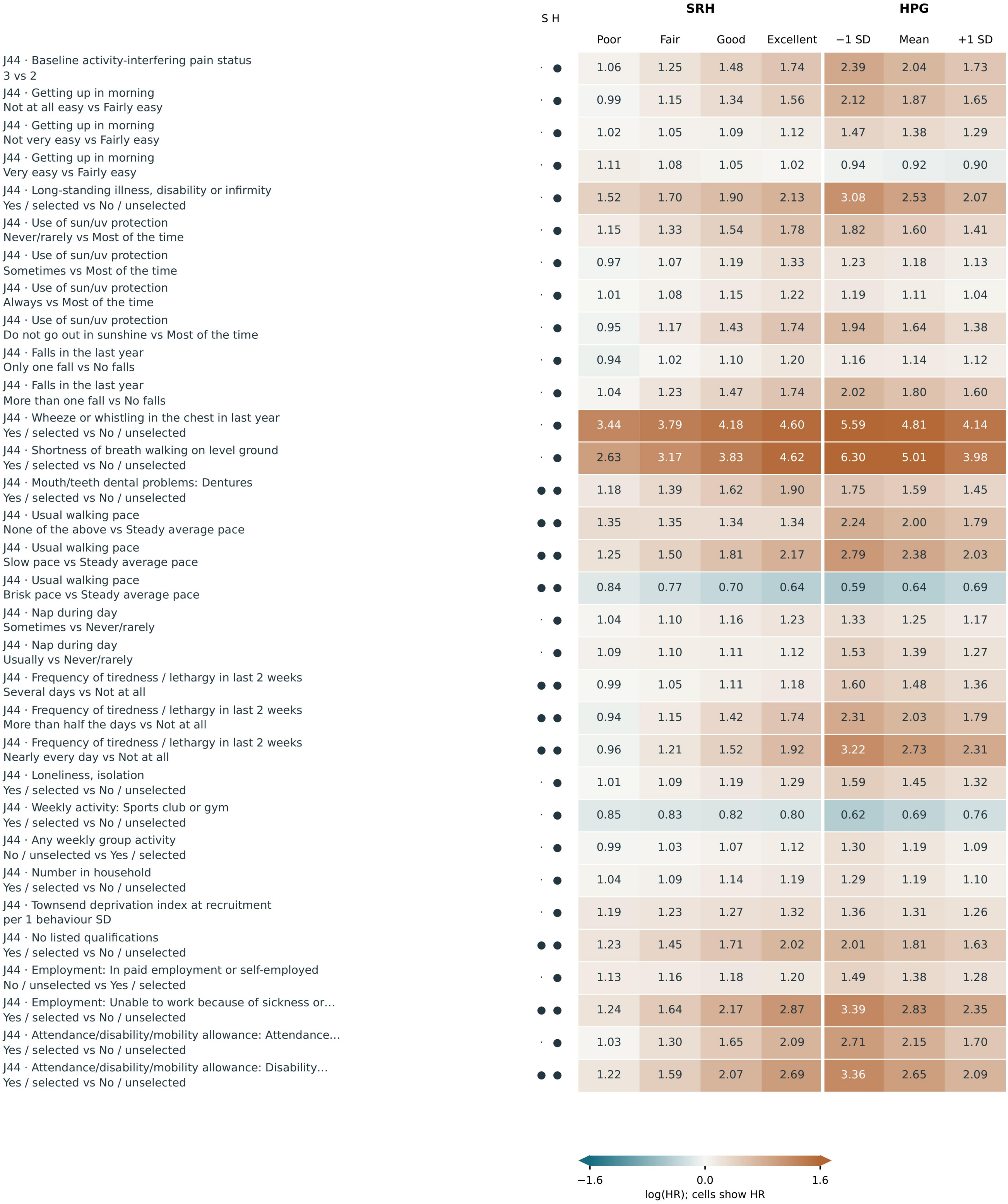

| | S | H | SRH | | | | HPG | | |
|---|---|---|---|---|---|---|---|---|---|
| | | | Poor | Fair | Good | Excellent | −1 SD | Mean | +1 SD |
| J44 · Baseline activity-interfering pain status<br>3 vs 2 | · | ● | 1.06 | 1.25 | 1.48 | 1.74 | 2.39 | 2.04 | 1.73 |
| J44 · Getting up in morning<br>Not at all easy vs Fairly easy | · | ● | 0.99 | 1.15 | 1.34 | 1.56 | 2.12 | 1.87 | 1.65 |
| J44 · Getting up in morning<br>Not very easy vs Fairly easy | · | ● | 1.02 | 1.05 | 1.09 | 1.12 | 1.47 | 1.38 | 1.29 |
| J44 · Getting up in morning<br>Very easy vs Fairly easy | · | ● | 1.11 | 1.08 | 1.05 | 1.02 | 0.94 | 0.92 | 0.90 |
| J44 · Long-standing illness, disability or infirmity<br>Yes / selected vs No / unselected | · | ● | 1.52 | 1.70 | 1.90 | 2.13 | 3.08 | 2.53 | 2.07 |
| J44 · Use of sun/uv protection<br>Never/rarely vs Most of the time | · | ● | 1.15 | 1.33 | 1.54 | 1.78 | 1.82 | 1.60 | 1.41 |
| J44 · Use of sun/uv protection<br>Sometimes vs Most of the time | · | ● | 0.97 | 1.07 | 1.19 | 1.33 | 1.23 | 1.18 | 1.13 |
| J44 · Use of sun/uv protection<br>Always vs Most of the time | · | ● | 1.01 | 1.08 | 1.15 | 1.22 | 1.19 | 1.11 | 1.04 |
| J44 · Use of sun/uv protection<br>Do not go out in sunshine vs Most of the time | · | ● | 0.95 | 1.17 | 1.43 | 1.74 | 1.94 | 1.64 | 1.38 |
| J44 · Falls in the last year<br>Only one fall vs No falls | · | ● | 0.94 | 1.02 | 1.10 | 1.20 | 1.16 | 1.14 | 1.12 |
| J44 · Falls in the last year<br>More than one fall vs No falls | · | ● | 1.04 | 1.23 | 1.47 | 1.74 | 2.02 | 1.80 | 1.60 |
| J44 · Wheeze or whistling in the chest in last year<br>Yes / selected vs No / unselected | · | ● | 3.44 | 3.79 | 4.18 | 4.60 | 5.59 | 4.81 | 4.14 |
| J44 · Shortness of breath walking on level ground<br>Yes / selected vs No / unselected | · | ● | 2.63 | 3.17 | 3.83 | 4.62 | 6.30 | 5.01 | 3.98 |
| J44 · Mouth/teeth dental problems: Dentures<br>Yes / selected vs No / unselected | ● | ● | 1.18 | 1.39 | 1.62 | 1.90 | 1.75 | 1.59 | 1.45 |
| J44 · Usual walking pace<br>None of the above vs Steady average pace | ● | ● | 1.35 | 1.35 | 1.34 | 1.34 | 2.24 | 2.00 | 1.79 |
| J44 · Usual walking pace<br>Slow pace vs Steady average pace | ● | ● | 1.25 | 1.50 | 1.81 | 2.17 | 2.79 | 2.38 | 2.03 |
| J44 · Usual walking pace<br>Brisk pace vs Steady average pace | ● | ● | 0.84 | 0.77 | 0.70 | 0.64 | 0.59 | 0.64 | 0.69 |
| J44 · Nap during day<br>Sometimes vs Never/rarely | · | ● | 1.04 | 1.10 | 1.16 | 1.23 | 1.33 | 1.25 | 1.17 |
| J44 · Nap during day<br>Usually vs Never/rarely | · | ● | 1.09 | 1.10 | 1.11 | 1.12 | 1.53 | 1.39 | 1.27 |
| J44 · Frequency of tiredness / lethargy in last 2 weeks<br>Several days vs Not at all | ● | ● | 0.99 | 1.05 | 1.11 | 1.18 | 1.60 | 1.48 | 1.36 |
| J44 · Frequency of tiredness / lethargy in last 2 weeks<br>More than half the days vs Not at all | ● | ● | 0.94 | 1.15 | 1.42 | 1.74 | 2.31 | 2.03 | 1.79 |
| J44 · Frequency of tiredness / lethargy in last 2 weeks<br>Nearly every day vs Not at all | ● | ● | 0.96 | 1.21 | 1.52 | 1.92 | 3.22 | 2.73 | 2.31 |
| J44 · Loneliness, isolation<br>Yes / selected vs No / unselected | · | ● | 1.01 | 1.09 | 1.19 | 1.29 | 1.59 | 1.45 | 1.32 |
| J44 · Weekly activity: Sports club or gym<br>Yes / selected vs No / unselected | · | ● | 0.85 | 0.83 | 0.82 | 0.80 | 0.62 | 0.69 | 0.76 |
| J44 · Any weekly group activity<br>No / unselected vs Yes / selected | · | ● | 0.99 | 1.03 | 1.07 | 1.12 | 1.30 | 1.19 | 1.09 |
| J44 · Number in household<br>Yes / selected vs No / unselected | · | ● | 1.04 | 1.09 | 1.14 | 1.19 | 1.29 | 1.19 | 1.10 |
| J44 · Townsend deprivation index at recruitment<br>per 1 behaviour SD | · | ● | 1.19 | 1.23 | 1.27 | 1.32 | 1.36 | 1.31 | 1.26 |
| J44 · No listed qualifications<br>Yes / selected vs No / unselected | ● | ● | 1.23 | 1.45 | 1.71 | 2.02 | 2.01 | 1.81 | 1.63 |
| J44 · Employment: In paid employment or self-employed<br>No / unselected vs Yes / selected | · | ● | 1.13 | 1.16 | 1.18 | 1.20 | 1.49 | 1.38 | 1.28 |
| J44 · Employment: Unable to work because of sickness or…<br>Yes / selected vs No / unselected | ● | ● | 1.24 | 1.64 | 2.17 | 2.87 | 3.39 | 2.83 | 2.35 |
| J44 · Attendance/disability/mobility allowance: Attendance…<br>Yes / selected vs No / unselected | · | ● | 1.03 | 1.30 | 1.65 | 2.09 | 2.71 | 2.15 | 1.70 |
| J44 · Attendance/disability/mobility allowance: Disability…<br>Yes / selected vs No / unselected | ● | ● | 1.22 | 1.59 | 2.07 | 2.69 | 3.36 | 2.65 | 2.09 |



**Supplementary Fig. S24. Behaviour–disease associations across SRH and HPG levels (continued, page 10 of 17).**

Rows show additional behavioural contrasts using the same models and colour scales. Numbers give hazard ratios; dots in S/H identify Bonferroni-significant parent interactions and × denotes an unavailable estimate.

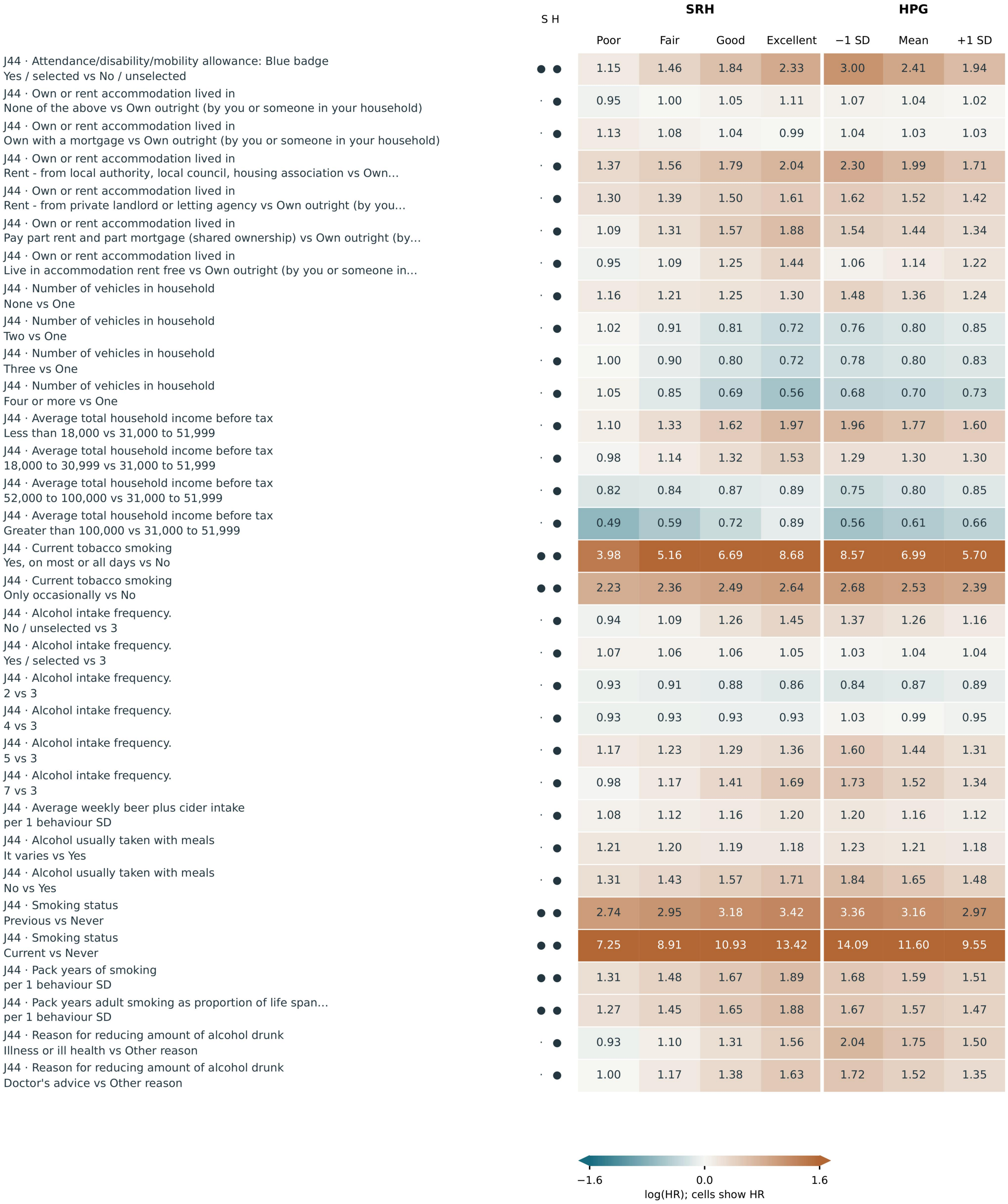

| | S | H | SRH | | | | HPG | | |
|---|---|---|---|---|---|---|---|---|---|
| | | | Poor | Fair | Good | Excellent | −1 SD | Mean | +1 SD |
| J44 · Attendance/disability/mobility allowance: Blue badge<br>Yes / selected vs No / unselected | ● | ● | 1.15 | 1.46 | 1.84 | 2.33 | 3.00 | 2.41 | 1.94 |
| J44 · Own or rent accommodation lived in<br>None of the above vs Own outright (by you or someone in your household) | · | ● | 0.95 | 1.00 | 1.05 | 1.11 | 1.07 | 1.04 | 1.02 |
| J44 · Own or rent accommodation lived in<br>Own with a mortgage vs Own outright (by you or someone in your household) | · | ● | 1.13 | 1.08 | 1.04 | 0.99 | 1.04 | 1.03 | 1.03 |
| J44 · Own or rent accommodation lived in<br>Rent - from local authority, local council, housing association vs Own… | · | ● | 1.37 | 1.56 | 1.79 | 2.04 | 2.30 | 1.99 | 1.71 |
| J44 · Own or rent accommodation lived in<br>Rent - from private landlord or letting agency vs Own outright (by you… | · | ● | 1.30 | 1.39 | 1.50 | 1.61 | 1.62 | 1.52 | 1.42 |
| J44 · Own or rent accommodation lived in<br>Pay part rent and part mortgage (shared ownership) vs Own outright (by… | · | ● | 1.09 | 1.31 | 1.57 | 1.88 | 1.54 | 1.44 | 1.34 |
| J44 · Own or rent accommodation lived in<br>Live in accommodation rent free vs Own outright (by you or someone in… | · | ● | 0.95 | 1.09 | 1.25 | 1.44 | 1.06 | 1.14 | 1.22 |
| J44 · Number of vehicles in household<br>None vs One | · | ● | 1.16 | 1.21 | 1.25 | 1.30 | 1.48 | 1.36 | 1.24 |
| J44 · Number of vehicles in household<br>Two vs One | · | ● | 1.02 | 0.91 | 0.81 | 0.72 | 0.76 | 0.80 | 0.85 |
| J44 · Number of vehicles in household<br>Three vs One | · | ● | 1.00 | 0.90 | 0.80 | 0.72 | 0.78 | 0.80 | 0.83 |
| J44 · Number of vehicles in household<br>Four or more vs One | · | ● | 1.05 | 0.85 | 0.69 | 0.56 | 0.68 | 0.70 | 0.73 |
| J44 · Average total household income before tax<br>Less than 18,000 vs 31,000 to 51,999 | · | ● | 1.10 | 1.33 | 1.62 | 1.97 | 1.96 | 1.77 | 1.60 |
| J44 · Average total household income before tax<br>18,000 to 30,999 vs 31,000 to 51,999 | · | ● | 0.98 | 1.14 | 1.32 | 1.53 | 1.29 | 1.30 | 1.30 |
| J44 · Average total household income before tax<br>52,000 to 100,000 vs 31,000 to 51,999 | · | ● | 0.82 | 0.84 | 0.87 | 0.89 | 0.75 | 0.80 | 0.85 |
| J44 · Average total household income before tax<br>Greater than 100,000 vs 31,000 to 51,999 | · | ● | 0.49 | 0.59 | 0.72 | 0.89 | 0.56 | 0.61 | 0.66 |
| J44 · Current tobacco smoking<br>Yes, on most or all days vs No | ● | ● | 3.98 | 5.16 | 6.69 | 8.68 | 8.57 | 6.99 | 5.70 |
| J44 · Current tobacco smoking<br>Only occasionally vs No | ● | ● | 2.23 | 2.36 | 2.49 | 2.64 | 2.68 | 2.53 | 2.39 |
| J44 · Alcohol intake frequency.<br>No / unselected vs 3 | · | ● | 0.94 | 1.09 | 1.26 | 1.45 | 1.37 | 1.26 | 1.16 |
| J44 · Alcohol intake frequency.<br>Yes / selected vs 3 | · | ● | 1.07 | 1.06 | 1.06 | 1.05 | 1.03 | 1.04 | 1.04 |
| J44 · Alcohol intake frequency.<br>2 vs 3 | · | ● | 0.93 | 0.91 | 0.88 | 0.86 | 0.84 | 0.87 | 0.89 |
| J44 · Alcohol intake frequency.<br>4 vs 3 | · | ● | 0.93 | 0.93 | 0.93 | 0.93 | 1.03 | 0.99 | 0.95 |
| J44 · Alcohol intake frequency.<br>5 vs 3 | · | ● | 1.17 | 1.23 | 1.29 | 1.36 | 1.60 | 1.44 | 1.31 |
| J44 · Alcohol intake frequency.<br>7 vs 3 | · | ● | 0.98 | 1.17 | 1.41 | 1.69 | 1.73 | 1.52 | 1.34 |
| J44 · Average weekly beer plus cider intake<br>per 1 behaviour SD | · | ● | 1.08 | 1.12 | 1.16 | 1.20 | 1.20 | 1.16 | 1.12 |
| J44 · Alcohol usually taken with meals<br>It varies vs Yes | · | ● | 1.21 | 1.20 | 1.19 | 1.18 | 1.23 | 1.21 | 1.18 |
| J44 · Alcohol usually taken with meals<br>No vs Yes | · | ● | 1.31 | 1.43 | 1.57 | 1.71 | 1.84 | 1.65 | 1.48 |
| J44 · Smoking status<br>Previous vs Never | ● | ● | 2.74 | 2.95 | 3.18 | 3.42 | 3.36 | 3.16 | 2.97 |
| J44 · Smoking status<br>Current vs Never | ● | ● | 7.25 | 8.91 | 10.93 | 13.42 | 14.09 | 11.60 | 9.55 |
| J44 · Pack years of smoking<br>per 1 behaviour SD | ● | ● | 1.31 | 1.48 | 1.67 | 1.89 | 1.68 | 1.59 | 1.51 |
| J44 · Pack years adult smoking as proportion of life span…<br>per 1 behaviour SD | ● | ● | 1.27 | 1.45 | 1.65 | 1.88 | 1.67 | 1.57 | 1.47 |
| J44 · Reason for reducing amount of alcohol drunk<br>Illness or ill health vs Other reason | · | ● | 0.93 | 1.10 | 1.31 | 1.56 | 2.04 | 1.75 | 1.50 |
| J44 · Reason for reducing amount of alcohol drunk<br>Doctor's advice vs Other reason | · | ● | 1.00 | 1.17 | 1.38 | 1.63 | 1.72 | 1.52 | 1.35 |



**Supplementary Fig. S24. Behaviour–disease associations across SRH and HPG levels (continued, page 11 of 17).**
Rows show additional behavioural contrasts using the same models and colour scales. Numbers give hazard ratios; dots in S/H identify Bonferroni-significant parent interactions and × denotes an unavailable estimate.

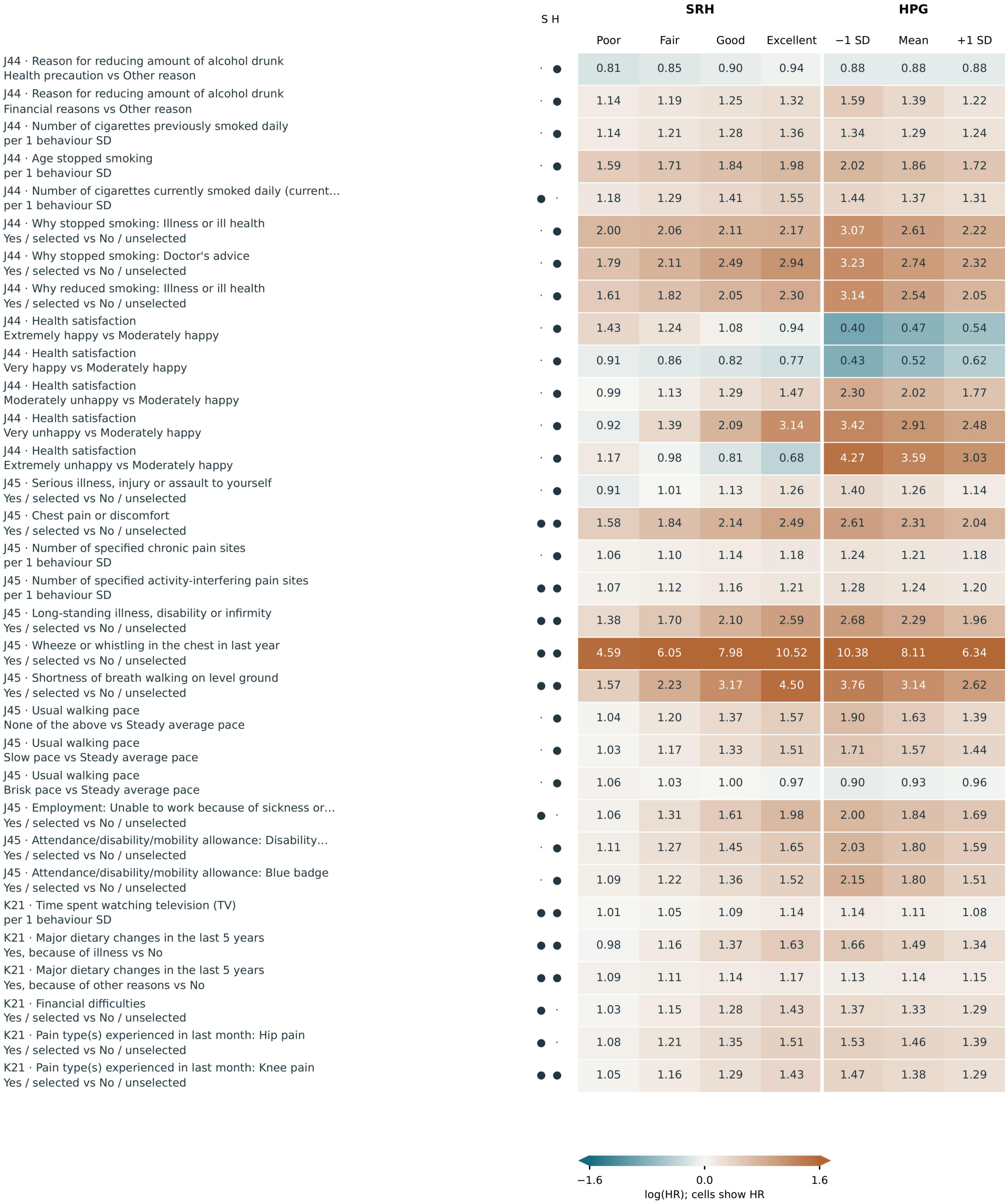

| | S | H | SRH | | | | HPG | | |
|---|---|---|---|---|---|---|---|---|---|
| | | | Poor | Fair | Good | Excellent | −1 SD | Mean | +1 SD |
| J44 · Reason for reducing amount of alcohol drunk<br>Health precaution vs Other reason | · | ● | 0.81 | 0.85 | 0.90 | 0.94 | 0.88 | 0.88 | 0.88 |
| J44 · Reason for reducing amount of alcohol drunk<br>Financial reasons vs Other reason | · | ● | 1.14 | 1.19 | 1.25 | 1.32 | 1.59 | 1.39 | 1.22 |
| J44 · Number of cigarettes previously smoked daily<br>per 1 behaviour SD | · | ● | 1.14 | 1.21 | 1.28 | 1.36 | 1.34 | 1.29 | 1.24 |
| J44 · Age stopped smoking<br>per 1 behaviour SD | · | ● | 1.59 | 1.71 | 1.84 | 1.98 | 2.02 | 1.86 | 1.72 |
| J44 · Number of cigarettes currently smoked daily (current…<br>per 1 behaviour SD | ● | · | 1.18 | 1.29 | 1.41 | 1.55 | 1.44 | 1.37 | 1.31 |
| J44 · Why stopped smoking: Illness or ill health<br>Yes / selected vs No / unselected | · | ● | 2.00 | 2.06 | 2.11 | 2.17 | 3.07 | 2.61 | 2.22 |
| J44 · Why stopped smoking: Doctor's advice<br>Yes / selected vs No / unselected | · | ● | 1.79 | 2.11 | 2.49 | 2.94 | 3.23 | 2.74 | 2.32 |
| J44 · Why reduced smoking: Illness or ill health<br>Yes / selected vs No / unselected | · | ● | 1.61 | 1.82 | 2.05 | 2.30 | 3.14 | 2.54 | 2.05 |
| J44 · Health satisfaction<br>Extremely happy vs Moderately happy | · | ● | 1.43 | 1.24 | 1.08 | 0.94 | 0.40 | 0.47 | 0.54 |
| J44 · Health satisfaction<br>Very happy vs Moderately happy | · | ● | 0.91 | 0.86 | 0.82 | 0.77 | 0.43 | 0.52 | 0.62 |
| J44 · Health satisfaction<br>Moderately unhappy vs Moderately happy | · | ● | 0.99 | 1.13 | 1.29 | 1.47 | 2.30 | 2.02 | 1.77 |
| J44 · Health satisfaction<br>Very unhappy vs Moderately happy | · | ● | 0.92 | 1.39 | 2.09 | 3.14 | 3.42 | 2.91 | 2.48 |
| J44 · Health satisfaction<br>Extremely unhappy vs Moderately happy | · | ● | 1.17 | 0.98 | 0.81 | 0.68 | 4.27 | 3.59 | 3.03 |
| J45 · Serious illness, injury or assault to yourself<br>Yes / selected vs No / unselected | · | ● | 0.91 | 1.01 | 1.13 | 1.26 | 1.40 | 1.26 | 1.14 |
| J45 · Chest pain or discomfort<br>Yes / selected vs No / unselected | ● | ● | 1.58 | 1.84 | 2.14 | 2.49 | 2.61 | 2.31 | 2.04 |
| J45 · Number of specified chronic pain sites<br>per 1 behaviour SD | · | ● | 1.06 | 1.10 | 1.14 | 1.18 | 1.24 | 1.21 | 1.18 |
| J45 · Number of specified activity-interfering pain sites<br>per 1 behaviour SD | ● | ● | 1.07 | 1.12 | 1.16 | 1.21 | 1.28 | 1.24 | 1.20 |
| J45 · Long-standing illness, disability or infirmity<br>Yes / selected vs No / unselected | ● | ● | 1.38 | 1.70 | 2.10 | 2.59 | 2.68 | 2.29 | 1.96 |
| J45 · Wheeze or whistling in the chest in last year<br>Yes / selected vs No / unselected | ● | ● | 4.59 | 6.05 | 7.98 | 10.52 | 10.38 | 8.11 | 6.34 |
| J45 · Shortness of breath walking on level ground<br>Yes / selected vs No / unselected | ● | ● | 1.57 | 2.23 | 3.17 | 4.50 | 3.76 | 3.14 | 2.62 |
| J45 · Usual walking pace<br>None of the above vs Steady average pace | · | ● | 1.04 | 1.20 | 1.37 | 1.57 | 1.90 | 1.63 | 1.39 |
| J45 · Usual walking pace<br>Slow pace vs Steady average pace | · | ● | 1.03 | 1.17 | 1.33 | 1.51 | 1.71 | 1.57 | 1.44 |
| J45 · Usual walking pace<br>Brisk pace vs Steady average pace | · | ● | 1.06 | 1.03 | 1.00 | 0.97 | 0.90 | 0.93 | 0.96 |
| J45 · Employment: Unable to work because of sickness or…<br>Yes / selected vs No / unselected | ● | · | 1.06 | 1.31 | 1.61 | 1.98 | 2.00 | 1.84 | 1.69 |
| J45 · Attendance/disability/mobility allowance: Disability…<br>Yes / selected vs No / unselected | · | ● | 1.11 | 1.27 | 1.45 | 1.65 | 2.03 | 1.80 | 1.59 |
| J45 · Attendance/disability/mobility allowance: Blue badge<br>Yes / selected vs No / unselected | · | ● | 1.09 | 1.22 | 1.36 | 1.52 | 2.15 | 1.80 | 1.51 |
| K21 · Time spent watching television (TV)<br>per 1 behaviour SD | ● | ● | 1.01 | 1.05 | 1.09 | 1.14 | 1.14 | 1.11 | 1.08 |
| K21 · Major dietary changes in the last 5 years<br>Yes, because of illness vs No | ● | ● | 0.98 | 1.16 | 1.37 | 1.63 | 1.66 | 1.49 | 1.34 |
| K21 · Major dietary changes in the last 5 years<br>Yes, because of other reasons vs No | ● | ● | 1.09 | 1.11 | 1.14 | 1.17 | 1.13 | 1.14 | 1.15 |
| K21 · Financial difficulties<br>Yes / selected vs No / unselected | ● | · | 1.03 | 1.15 | 1.28 | 1.43 | 1.37 | 1.33 | 1.29 |
| K21 · Pain type(s) experienced in last month: Hip pain<br>Yes / selected vs No / unselected | ● | · | 1.08 | 1.21 | 1.35 | 1.51 | 1.53 | 1.46 | 1.39 |
| K21 · Pain type(s) experienced in last month: Knee pain<br>Yes / selected vs No / unselected | ● | ● | 1.05 | 1.16 | 1.29 | 1.43 | 1.47 | 1.38 | 1.29 |



**Supplementary Fig. S24. Behaviour–disease associations across SRH and HPG levels (continued, page 12 of 17).**

Rows show additional behavioural contrasts using the same models and colour scales. Numbers give hazard ratios; dots in S/H identify Bonferroni-significant parent interactions and × denotes an unavailable estimate.

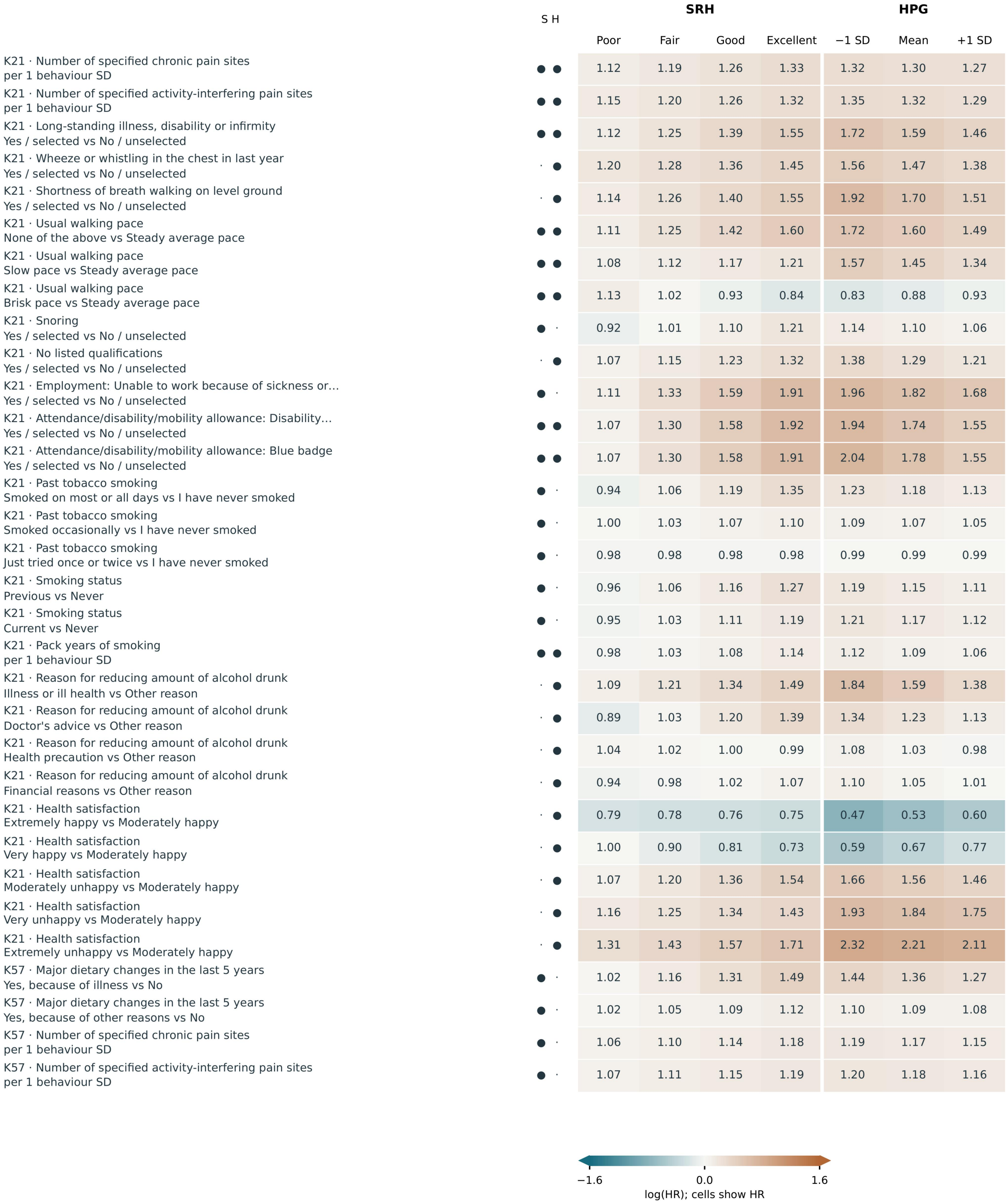

| | S | H | SRH | | | | HPG | | |
|---|---|---|---|---|---|---|---|---|---|
| | | | Poor | Fair | Good | Excellent | −1 SD | Mean | +1 SD |
| K21 · Number of specified chronic pain sites<br>per 1 behaviour SD | ● | ● | 1.12 | 1.19 | 1.26 | 1.33 | 1.32 | 1.30 | 1.27 |
| K21 · Number of specified activity-interfering pain sites<br>per 1 behaviour SD | ● | ● | 1.15 | 1.20 | 1.26 | 1.32 | 1.35 | 1.32 | 1.29 |
| K21 · Long-standing illness, disability or infirmity<br>Yes / selected vs No / unselected | ● | ● | 1.12 | 1.25 | 1.39 | 1.55 | 1.72 | 1.59 | 1.46 |
| K21 · Wheeze or whistling in the chest in last year<br>Yes / selected vs No / unselected | · | ● | 1.20 | 1.28 | 1.36 | 1.45 | 1.56 | 1.47 | 1.38 |
| K21 · Shortness of breath walking on level ground<br>Yes / selected vs No / unselected | · | ● | 1.14 | 1.26 | 1.40 | 1.55 | 1.92 | 1.70 | 1.51 |
| K21 · Usual walking pace<br>None of the above vs Steady average pace | ● | ● | 1.11 | 1.25 | 1.42 | 1.60 | 1.72 | 1.60 | 1.49 |
| K21 · Usual walking pace<br>Slow pace vs Steady average pace | ● | ● | 1.08 | 1.12 | 1.17 | 1.21 | 1.57 | 1.45 | 1.34 |
| K21 · Usual walking pace<br>Brisk pace vs Steady average pace | ● | ● | 1.13 | 1.02 | 0.93 | 0.84 | 0.83 | 0.88 | 0.93 |
| K21 · Snoring<br>Yes / selected vs No / unselected | ● | · | 0.92 | 1.01 | 1.10 | 1.21 | 1.14 | 1.10 | 1.06 |
| K21 · No listed qualifications<br>Yes / selected vs No / unselected | · | ● | 1.07 | 1.15 | 1.23 | 1.32 | 1.38 | 1.29 | 1.21 |
| K21 · Employment: Unable to work because of sickness or…<br>Yes / selected vs No / unselected | ● | · | 1.11 | 1.33 | 1.59 | 1.91 | 1.96 | 1.82 | 1.68 |
| K21 · Attendance/disability/mobility allowance: Disability…<br>Yes / selected vs No / unselected | ● | ● | 1.07 | 1.30 | 1.58 | 1.92 | 1.94 | 1.74 | 1.55 |
| K21 · Attendance/disability/mobility allowance: Blue badge<br>Yes / selected vs No / unselected | ● | ● | 1.07 | 1.30 | 1.58 | 1.91 | 2.04 | 1.78 | 1.55 |
| K21 · Past tobacco smoking<br>Smoked on most or all days vs I have never smoked | ● | · | 0.94 | 1.06 | 1.19 | 1.35 | 1.23 | 1.18 | 1.13 |
| K21 · Past tobacco smoking<br>Smoked occasionally vs I have never smoked | ● | · | 1.00 | 1.03 | 1.07 | 1.10 | 1.09 | 1.07 | 1.05 |
| K21 · Past tobacco smoking<br>Just tried once or twice vs I have never smoked | ● | · | 0.98 | 0.98 | 0.98 | 0.98 | 0.99 | 0.99 | 0.99 |
| K21 · Smoking status<br>Previous vs Never | ● | · | 0.96 | 1.06 | 1.16 | 1.27 | 1.19 | 1.15 | 1.11 |
| K21 · Smoking status<br>Current vs Never | ● | · | 0.95 | 1.03 | 1.11 | 1.19 | 1.21 | 1.17 | 1.12 |
| K21 · Pack years of smoking<br>per 1 behaviour SD | ● | ● | 0.98 | 1.03 | 1.08 | 1.14 | 1.12 | 1.09 | 1.06 |
| K21 · Reason for reducing amount of alcohol drunk<br>Illness or ill health vs Other reason | · | ● | 1.09 | 1.21 | 1.34 | 1.49 | 1.84 | 1.59 | 1.38 |
| K21 · Reason for reducing amount of alcohol drunk<br>Doctor's advice vs Other reason | · | ● | 0.89 | 1.03 | 1.20 | 1.39 | 1.34 | 1.23 | 1.13 |
| K21 · Reason for reducing amount of alcohol drunk<br>Health precaution vs Other reason | · | ● | 1.04 | 1.02 | 1.00 | 0.99 | 1.08 | 1.03 | 0.98 |
| K21 · Reason for reducing amount of alcohol drunk<br>Financial reasons vs Other reason | · | ● | 0.94 | 0.98 | 1.02 | 1.07 | 1.10 | 1.05 | 1.01 |
| K21 · Health satisfaction<br>Extremely happy vs Moderately happy | · | ● | 0.79 | 0.78 | 0.76 | 0.75 | 0.47 | 0.53 | 0.60 |
| K21 · Health satisfaction<br>Very happy vs Moderately happy | · | ● | 1.00 | 0.90 | 0.81 | 0.73 | 0.59 | 0.67 | 0.77 |
| K21 · Health satisfaction<br>Moderately unhappy vs Moderately happy | · | ● | 1.07 | 1.20 | 1.36 | 1.54 | 1.66 | 1.56 | 1.46 |
| K21 · Health satisfaction<br>Very unhappy vs Moderately happy | · | ● | 1.16 | 1.25 | 1.34 | 1.43 | 1.93 | 1.84 | 1.75 |
| K21 · Health satisfaction<br>Extremely unhappy vs Moderately happy | · | ● | 1.31 | 1.43 | 1.57 | 1.71 | 2.32 | 2.21 | 2.11 |
| K57 · Major dietary changes in the last 5 years<br>Yes, because of illness vs No | ● | · | 1.02 | 1.16 | 1.31 | 1.49 | 1.44 | 1.36 | 1.27 |
| K57 · Major dietary changes in the last 5 years<br>Yes, because of other reasons vs No | ● | · | 1.02 | 1.05 | 1.09 | 1.12 | 1.10 | 1.09 | 1.08 |
| K57 · Number of specified chronic pain sites<br>per 1 behaviour SD | ● | · | 1.06 | 1.10 | 1.14 | 1.18 | 1.19 | 1.17 | 1.15 |
| K57 · Number of specified activity-interfering pain sites<br>per 1 behaviour SD | ● | · | 1.07 | 1.11 | 1.15 | 1.19 | 1.20 | 1.18 | 1.16 |



**Supplementary Fig. S24. Behaviour–disease associations across SRH and HPG levels (continued, page 13 of 17).**

Rows show additional behavioural contrasts using the same models and colour scales. Numbers give hazard ratios; dots in S/H identify Bonferroni-significant parent interactions and × denotes an unavailable estimate.

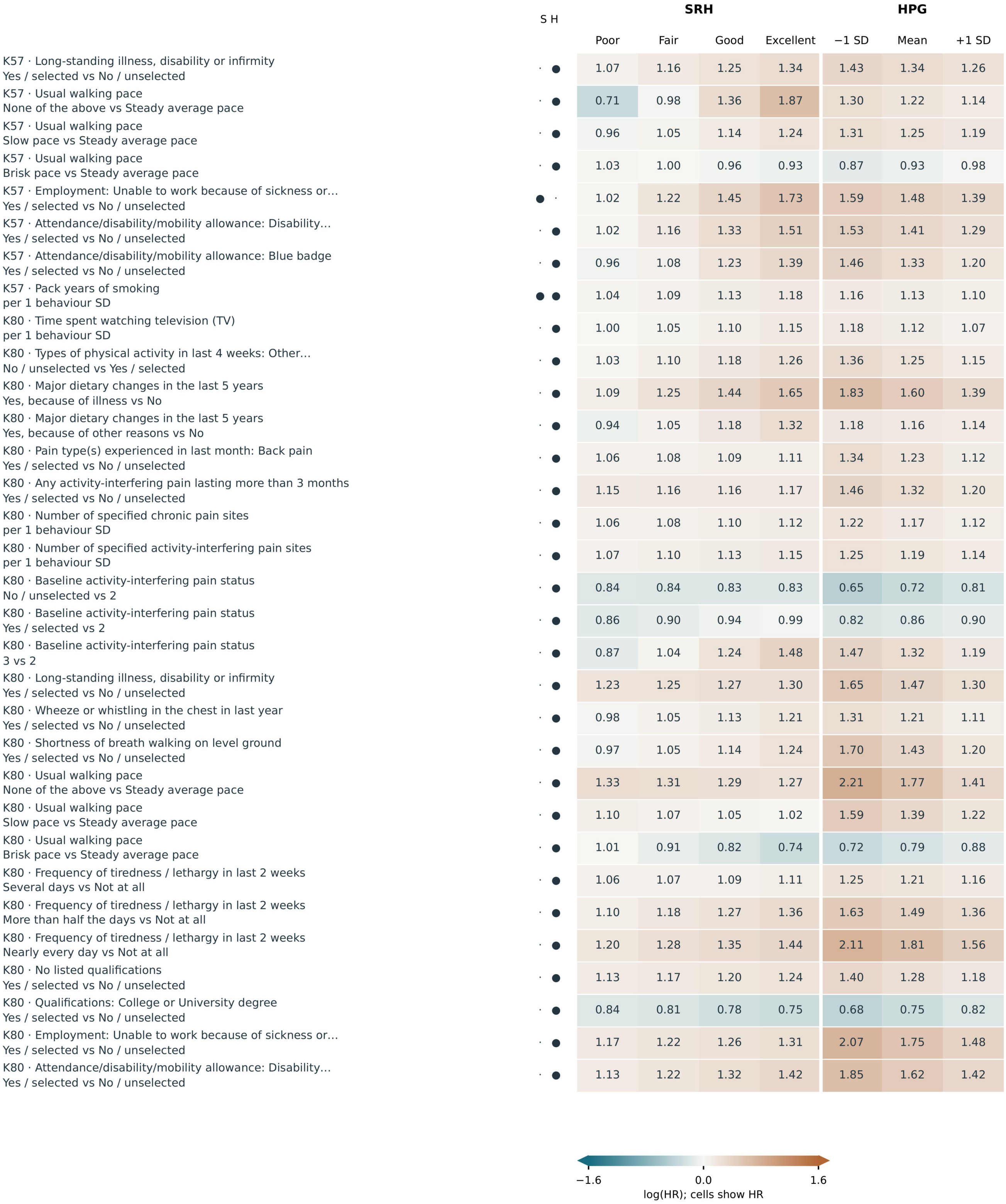

| | S | H | SRH | | | | HPG | | |
|---|---|---|---|---|---|---|---|---|---|
| | | | Poor | Fair | Good | Excellent | −1 SD | Mean | +1 SD |
| K57 · Long-standing illness, disability or infirmity<br>Yes / selected vs No / unselected | · | ● | 1.07 | 1.16 | 1.25 | 1.34 | 1.43 | 1.34 | 1.26 |
| K57 · Usual walking pace<br>None of the above vs Steady average pace | · | ● | 0.71 | 0.98 | 1.36 | 1.87 | 1.30 | 1.22 | 1.14 |
| K57 · Usual walking pace<br>Slow pace vs Steady average pace | · | ● | 0.96 | 1.05 | 1.14 | 1.24 | 1.31 | 1.25 | 1.19 |
| K57 · Usual walking pace<br>Brisk pace vs Steady average pace | · | ● | 1.03 | 1.00 | 0.96 | 0.93 | 0.87 | 0.93 | 0.98 |
| K57 · Employment: Unable to work because of sickness or…<br>Yes / selected vs No / unselected | ● | · | 1.02 | 1.22 | 1.45 | 1.73 | 1.59 | 1.48 | 1.39 |
| K57 · Attendance/disability/mobility allowance: Disability…<br>Yes / selected vs No / unselected | · | ● | 1.02 | 1.16 | 1.33 | 1.51 | 1.53 | 1.41 | 1.29 |
| K57 · Attendance/disability/mobility allowance: Blue badge<br>Yes / selected vs No / unselected | · | ● | 0.96 | 1.08 | 1.23 | 1.39 | 1.46 | 1.33 | 1.20 |
| K57 · Pack years of smoking<br>per 1 behaviour SD | ● | ● | 1.04 | 1.09 | 1.13 | 1.18 | 1.16 | 1.13 | 1.10 |
| K80 · Time spent watching television (TV)<br>per 1 behaviour SD | · | ● | 1.00 | 1.05 | 1.10 | 1.15 | 1.18 | 1.12 | 1.07 |
| K80 · Types of physical activity in last 4 weeks: Other…<br>No / unselected vs Yes / selected | · | ● | 1.03 | 1.10 | 1.18 | 1.26 | 1.36 | 1.25 | 1.15 |
| K80 · Major dietary changes in the last 5 years<br>Yes, because of illness vs No | · | ● | 1.09 | 1.25 | 1.44 | 1.65 | 1.83 | 1.60 | 1.39 |
| K80 · Major dietary changes in the last 5 years<br>Yes, because of other reasons vs No | · | ● | 0.94 | 1.05 | 1.18 | 1.32 | 1.18 | 1.16 | 1.14 |
| K80 · Pain type(s) experienced in last month: Back pain<br>Yes / selected vs No / unselected | · | ● | 1.06 | 1.08 | 1.09 | 1.11 | 1.34 | 1.23 | 1.12 |
| K80 · Any activity-interfering pain lasting more than 3 months<br>Yes / selected vs No / unselected | · | ● | 1.15 | 1.16 | 1.16 | 1.17 | 1.46 | 1.32 | 1.20 |
| K80 · Number of specified chronic pain sites<br>per 1 behaviour SD | · | ● | 1.06 | 1.08 | 1.10 | 1.12 | 1.22 | 1.17 | 1.12 |
| K80 · Number of specified activity-interfering pain sites<br>per 1 behaviour SD | · | ● | 1.07 | 1.10 | 1.13 | 1.15 | 1.25 | 1.19 | 1.14 |
| K80 · Baseline activity-interfering pain status<br>No / unselected vs 2 | · | ● | 0.84 | 0.84 | 0.83 | 0.83 | 0.65 | 0.72 | 0.81 |
| K80 · Baseline activity-interfering pain status<br>Yes / selected vs 2 | · | ● | 0.86 | 0.90 | 0.94 | 0.99 | 0.82 | 0.86 | 0.90 |
| K80 · Baseline activity-interfering pain status<br>3 vs 2 | · | ● | 0.87 | 1.04 | 1.24 | 1.48 | 1.47 | 1.32 | 1.19 |
| K80 · Long-standing illness, disability or infirmity<br>Yes / selected vs No / unselected | · | ● | 1.23 | 1.25 | 1.27 | 1.30 | 1.65 | 1.47 | 1.30 |
| K80 · Wheeze or whistling in the chest in last year<br>Yes / selected vs No / unselected | · | ● | 0.98 | 1.05 | 1.13 | 1.21 | 1.31 | 1.21 | 1.11 |
| K80 · Shortness of breath walking on level ground<br>Yes / selected vs No / unselected | · | ● | 0.97 | 1.05 | 1.14 | 1.24 | 1.70 | 1.43 | 1.20 |
| K80 · Usual walking pace<br>None of the above vs Steady average pace | · | ● | 1.33 | 1.31 | 1.29 | 1.27 | 2.21 | 1.77 | 1.41 |
| K80 · Usual walking pace<br>Slow pace vs Steady average pace | · | ● | 1.10 | 1.07 | 1.05 | 1.02 | 1.59 | 1.39 | 1.22 |
| K80 · Usual walking pace<br>Brisk pace vs Steady average pace | · | ● | 1.01 | 0.91 | 0.82 | 0.74 | 0.72 | 0.79 | 0.88 |
| K80 · Frequency of tiredness / lethargy in last 2 weeks<br>Several days vs Not at all | · | ● | 1.06 | 1.07 | 1.09 | 1.11 | 1.25 | 1.21 | 1.16 |
| K80 · Frequency of tiredness / lethargy in last 2 weeks<br>More than half the days vs Not at all | · | ● | 1.10 | 1.18 | 1.27 | 1.36 | 1.63 | 1.49 | 1.36 |
| K80 · Frequency of tiredness / lethargy in last 2 weeks<br>Nearly every day vs Not at all | · | ● | 1.20 | 1.28 | 1.35 | 1.44 | 2.11 | 1.81 | 1.56 |
| K80 · No listed qualifications<br>Yes / selected vs No / unselected | · | ● | 1.13 | 1.17 | 1.20 | 1.24 | 1.40 | 1.28 | 1.18 |
| K80 · Qualifications: College or University degree<br>Yes / selected vs No / unselected | · | ● | 0.84 | 0.81 | 0.78 | 0.75 | 0.68 | 0.75 | 0.82 |
| K80 · Employment: Unable to work because of sickness or…<br>Yes / selected vs No / unselected | · | ● | 1.17 | 1.22 | 1.26 | 1.31 | 2.07 | 1.75 | 1.48 |
| K80 · Attendance/disability/mobility allowance: Disability…<br>Yes / selected vs No / unselected | · | ● | 1.13 | 1.22 | 1.32 | 1.42 | 1.85 | 1.62 | 1.42 |



**Supplementary Fig. S24. Behaviour–disease associations across SRH and HPG levels (continued, page 14 of 17).**
Rows show additional behavioural contrasts using the same models and colour scales. Numbers give hazard ratios; dots in S/H identify Bonferroni-significant parent interactions and × denotes an unavailable estimate.

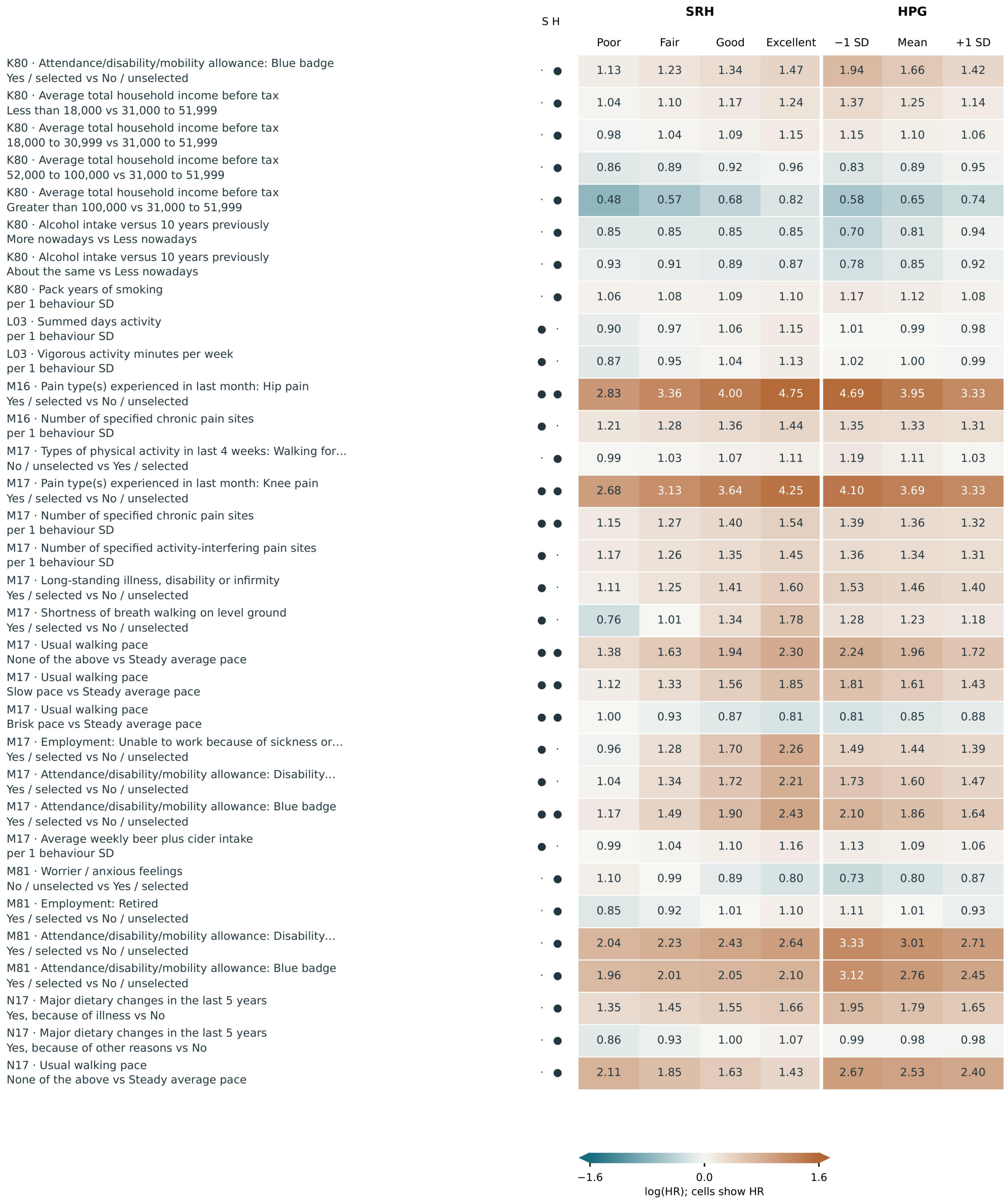

| | S | H | SRH | | | | HPG | | |
|---|---|---|---|---|---|---|---|---|---|
| | | | Poor | Fair | Good | Excellent | −1 SD | Mean | +1 SD |
| K80 · Attendance/disability/mobility allowance: Blue badge<br>Yes / selected vs No / unselected | · | ● | 1.13 | 1.23 | 1.34 | 1.47 | 1.94 | 1.66 | 1.42 |
| K80 · Average total household income before tax<br>Less than 18,000 vs 31,000 to 51,999 | · | ● | 1.04 | 1.10 | 1.17 | 1.24 | 1.37 | 1.25 | 1.14 |
| K80 · Average total household income before tax<br>18,000 to 30,999 vs 31,000 to 51,999 | · | ● | 0.98 | 1.04 | 1.09 | 1.15 | 1.15 | 1.10 | 1.06 |
| K80 · Average total household income before tax<br>52,000 to 100,000 vs 31,000 to 51,999 | · | ● | 0.86 | 0.89 | 0.92 | 0.96 | 0.83 | 0.89 | 0.95 |
| K80 · Average total household income before tax<br>Greater than 100,000 vs 31,000 to 51,999 | · | ● | 0.48 | 0.57 | 0.68 | 0.82 | 0.58 | 0.65 | 0.74 |
| K80 · Alcohol intake versus 10 years previously<br>More nowadays vs Less nowadays | · | ● | 0.85 | 0.85 | 0.85 | 0.85 | 0.70 | 0.81 | 0.94 |
| K80 · Alcohol intake versus 10 years previously<br>About the same vs Less nowadays | · | ● | 0.93 | 0.91 | 0.89 | 0.87 | 0.78 | 0.85 | 0.92 |
| K80 · Pack years of smoking<br>per 1 behaviour SD | · | ● | 1.06 | 1.08 | 1.09 | 1.10 | 1.17 | 1.12 | 1.08 |
| L03 · Summed days activity<br>per 1 behaviour SD | ● | · | 0.90 | 0.97 | 1.06 | 1.15 | 1.01 | 0.99 | 0.98 |
| L03 · Vigorous activity minutes per week<br>per 1 behaviour SD | ● | · | 0.87 | 0.95 | 1.04 | 1.13 | 1.02 | 1.00 | 0.99 |
| M16 · Pain type(s) experienced in last month: Hip pain<br>Yes / selected vs No / unselected | ● | ● | 2.83 | 3.36 | 4.00 | 4.75 | 4.69 | 3.95 | 3.33 |
| M16 · Number of specified chronic pain sites<br>per 1 behaviour SD | ● | · | 1.21 | 1.28 | 1.36 | 1.44 | 1.35 | 1.33 | 1.31 |
| M17 · Types of physical activity in last 4 weeks: Walking for…<br>No / unselected vs Yes / selected | · | ● | 0.99 | 1.03 | 1.07 | 1.11 | 1.19 | 1.11 | 1.03 |
| M17 · Pain type(s) experienced in last month: Knee pain<br>Yes / selected vs No / unselected | ● | ● | 2.68 | 3.13 | 3.64 | 4.25 | 4.10 | 3.69 | 3.33 |
| M17 · Number of specified chronic pain sites<br>per 1 behaviour SD | ● | ● | 1.15 | 1.27 | 1.40 | 1.54 | 1.39 | 1.36 | 1.32 |
| M17 · Number of specified activity-interfering pain sites<br>per 1 behaviour SD | ● | · | 1.17 | 1.26 | 1.35 | 1.45 | 1.36 | 1.34 | 1.31 |
| M17 · Long-standing illness, disability or infirmity<br>Yes / selected vs No / unselected | ● | · | 1.11 | 1.25 | 1.41 | 1.60 | 1.53 | 1.46 | 1.40 |
| M17 · Shortness of breath walking on level ground<br>Yes / selected vs No / unselected | ● | · | 0.76 | 1.01 | 1.34 | 1.78 | 1.28 | 1.23 | 1.18 |
| M17 · Usual walking pace<br>None of the above vs Steady average pace | ● | ● | 1.38 | 1.63 | 1.94 | 2.30 | 2.24 | 1.96 | 1.72 |
| M17 · Usual walking pace<br>Slow pace vs Steady average pace | ● | ● | 1.12 | 1.33 | 1.56 | 1.85 | 1.81 | 1.61 | 1.43 |
| M17 · Usual walking pace<br>Brisk pace vs Steady average pace | ● | ● | 1.00 | 0.93 | 0.87 | 0.81 | 0.81 | 0.85 | 0.88 |
| M17 · Employment: Unable to work because of sickness or…<br>Yes / selected vs No / unselected | ● | · | 0.96 | 1.28 | 1.70 | 2.26 | 1.49 | 1.44 | 1.39 |
| M17 · Attendance/disability/mobility allowance: Disability…<br>Yes / selected vs No / unselected | ● | · | 1.04 | 1.34 | 1.72 | 2.21 | 1.73 | 1.60 | 1.47 |
| M17 · Attendance/disability/mobility allowance: Blue badge<br>Yes / selected vs No / unselected | ● | ● | 1.17 | 1.49 | 1.90 | 2.43 | 2.10 | 1.86 | 1.64 |
| M17 · Average weekly beer plus cider intake<br>per 1 behaviour SD | ● | · | 0.99 | 1.04 | 1.10 | 1.16 | 1.13 | 1.09 | 1.06 |
| M81 · Worrier / anxious feelings<br>No / unselected vs Yes / selected | · | ● | 1.10 | 0.99 | 0.89 | 0.80 | 0.73 | 0.80 | 0.87 |
| M81 · Employment: Retired<br>Yes / selected vs No / unselected | · | ● | 0.85 | 0.92 | 1.01 | 1.10 | 1.11 | 1.01 | 0.93 |
| M81 · Attendance/disability/mobility allowance: Disability…<br>Yes / selected vs No / unselected | · | ● | 2.04 | 2.23 | 2.43 | 2.64 | 3.33 | 3.01 | 2.71 |
| M81 · Attendance/disability/mobility allowance: Blue badge<br>Yes / selected vs No / unselected | · | ● | 1.96 | 2.01 | 2.05 | 2.10 | 3.12 | 2.76 | 2.45 |
| N17 · Major dietary changes in the last 5 years<br>Yes, because of illness vs No | · | ● | 1.35 | 1.45 | 1.55 | 1.66 | 1.95 | 1.79 | 1.65 |
| N17 · Major dietary changes in the last 5 years<br>Yes, because of other reasons vs No | · | ● | 0.86 | 0.93 | 1.00 | 1.07 | 0.99 | 0.98 | 0.98 |
| N17 · Usual walking pace<br>None of the above vs Steady average pace | · | ● | 2.11 | 1.85 | 1.63 | 1.43 | 2.67 | 2.53 | 2.40 |



**Supplementary Fig. S24. Behaviour–disease associations across SRH and HPG levels (continued, page 15 of 17).**
Rows show additional behavioural contrasts using the same models and colour scales. Numbers give hazard ratios; dots in S/H identify Bonferroni-significant parent interactions and × denotes an unavailable estimate.

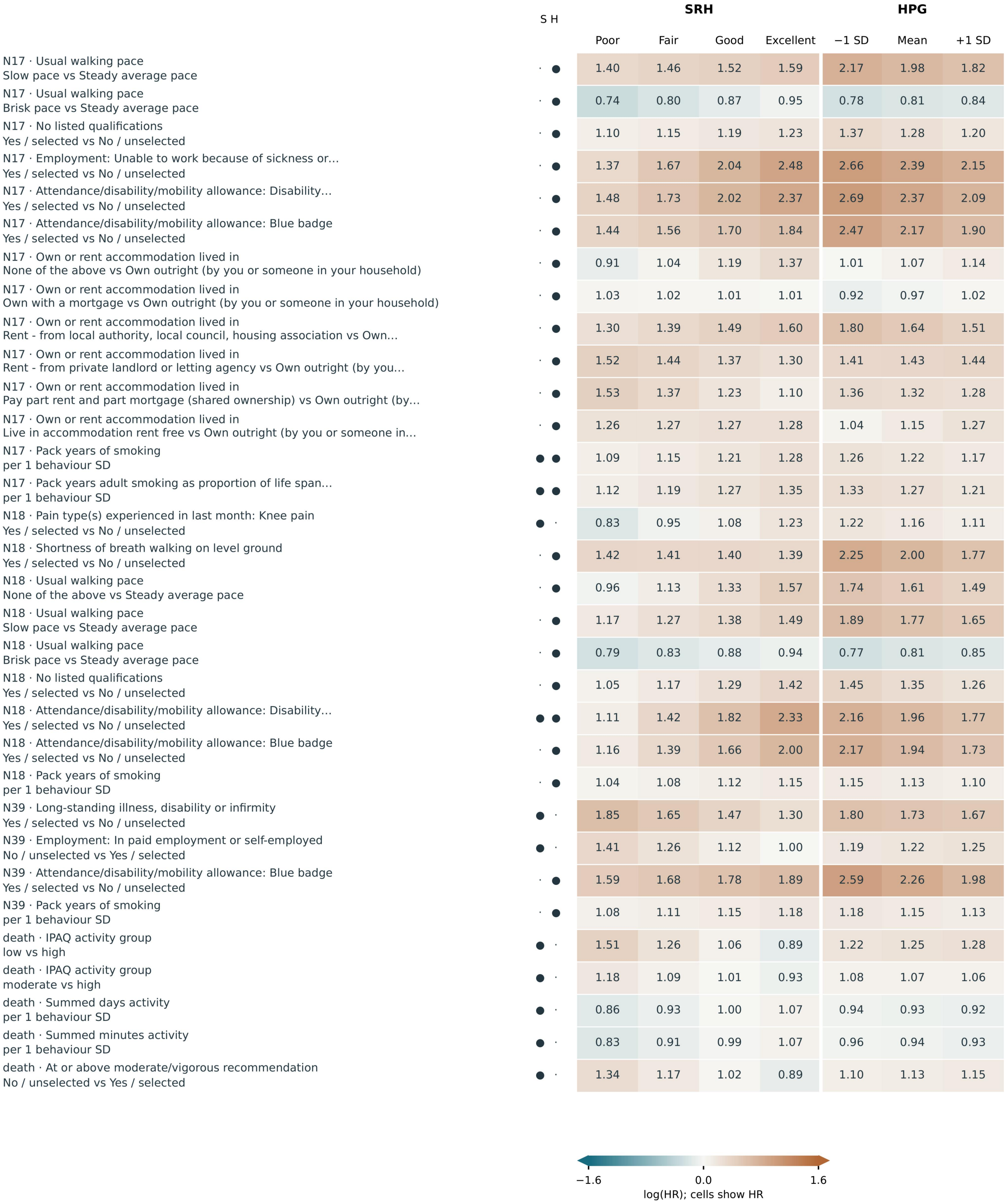

| | S | H | SRH | | | | HPG | | |
|---|---|---|---|---|---|---|---|---|---|
| | | | Poor | Fair | Good | Excellent | −1 SD | Mean | +1 SD |
| N17 · Usual walking pace<br>Slow pace vs Steady average pace | · | ● | 1.40 | 1.46 | 1.52 | 1.59 | 2.17 | 1.98 | 1.82 |
| N17 · Usual walking pace<br>Brisk pace vs Steady average pace | · | ● | 0.74 | 0.80 | 0.87 | 0.95 | 0.78 | 0.81 | 0.84 |
| N17 · No listed qualifications<br>Yes / selected vs No / unselected | · | ● | 1.10 | 1.15 | 1.19 | 1.23 | 1.37 | 1.28 | 1.20 |
| N17 · Employment: Unable to work because of sickness or…<br>Yes / selected vs No / unselected | · | ● | 1.37 | 1.67 | 2.04 | 2.48 | 2.66 | 2.39 | 2.15 |
| N17 · Attendance/disability/mobility allowance: Disability…<br>Yes / selected vs No / unselected | · | ● | 1.48 | 1.73 | 2.02 | 2.37 | 2.69 | 2.37 | 2.09 |
| N17 · Attendance/disability/mobility allowance: Blue badge<br>Yes / selected vs No / unselected | · | ● | 1.44 | 1.56 | 1.70 | 1.84 | 2.47 | 2.17 | 1.90 |
| N17 · Own or rent accommodation lived in<br>None of the above vs Own outright (by you or someone in your household) | · | ● | 0.91 | 1.04 | 1.19 | 1.37 | 1.01 | 1.07 | 1.14 |
| N17 · Own or rent accommodation lived in<br>Own with a mortgage vs Own outright (by you or someone in your household) | · | ● | 1.03 | 1.02 | 1.01 | 1.01 | 0.92 | 0.97 | 1.02 |
| N17 · Own or rent accommodation lived in<br>Rent - from local authority, local council, housing association vs Own… | · | ● | 1.30 | 1.39 | 1.49 | 1.60 | 1.80 | 1.64 | 1.51 |
| N17 · Own or rent accommodation lived in<br>Rent - from private landlord or letting agency vs Own outright (by you… | · | ● | 1.52 | 1.44 | 1.37 | 1.30 | 1.41 | 1.43 | 1.44 |
| N17 · Own or rent accommodation lived in<br>Pay part rent and part mortgage (shared ownership) vs Own outright (by… | · | ● | 1.53 | 1.37 | 1.23 | 1.10 | 1.36 | 1.32 | 1.28 |
| N17 · Own or rent accommodation lived in<br>Live in accommodation rent free vs Own outright (by you or someone in… | · | ● | 1.26 | 1.27 | 1.27 | 1.28 | 1.04 | 1.15 | 1.27 |
| N17 · Pack years of smoking<br>per 1 behaviour SD | ● | ● | 1.09 | 1.15 | 1.21 | 1.28 | 1.26 | 1.22 | 1.17 |
| N17 · Pack years adult smoking as proportion of life span…<br>per 1 behaviour SD | ● | ● | 1.12 | 1.19 | 1.27 | 1.35 | 1.33 | 1.27 | 1.21 |
| N18 · Pain type(s) experienced in last month: Knee pain<br>Yes / selected vs No / unselected | ● | · | 0.83 | 0.95 | 1.08 | 1.23 | 1.22 | 1.16 | 1.11 |
| N18 · Shortness of breath walking on level ground<br>Yes / selected vs No / unselected | · | ● | 1.42 | 1.41 | 1.40 | 1.39 | 2.25 | 2.00 | 1.77 |
| N18 · Usual walking pace<br>None of the above vs Steady average pace | · | ● | 0.96 | 1.13 | 1.33 | 1.57 | 1.74 | 1.61 | 1.49 |
| N18 · Usual walking pace<br>Slow pace vs Steady average pace | · | ● | 1.17 | 1.27 | 1.38 | 1.49 | 1.89 | 1.77 | 1.65 |
| N18 · Usual walking pace<br>Brisk pace vs Steady average pace | · | ● | 0.79 | 0.83 | 0.88 | 0.94 | 0.77 | 0.81 | 0.85 |
| N18 · No listed qualifications<br>Yes / selected vs No / unselected | · | ● | 1.05 | 1.17 | 1.29 | 1.42 | 1.45 | 1.35 | 1.26 |
| N18 · Attendance/disability/mobility allowance: Disability…<br>Yes / selected vs No / unselected | ● | ● | 1.11 | 1.42 | 1.82 | 2.33 | 2.16 | 1.96 | 1.77 |
| N18 · Attendance/disability/mobility allowance: Blue badge<br>Yes / selected vs No / unselected | · | ● | 1.16 | 1.39 | 1.66 | 2.00 | 2.17 | 1.94 | 1.73 |
| N18 · Pack years of smoking<br>per 1 behaviour SD | · | ● | 1.04 | 1.08 | 1.12 | 1.15 | 1.15 | 1.13 | 1.10 |
| N39 · Long-standing illness, disability or infirmity<br>Yes / selected vs No / unselected | ● | · | 1.85 | 1.65 | 1.47 | 1.30 | 1.80 | 1.73 | 1.67 |
| N39 · Employment: In paid employment or self-employed<br>No / unselected vs Yes / selected | ● | · | 1.41 | 1.26 | 1.12 | 1.00 | 1.19 | 1.22 | 1.25 |
| N39 · Attendance/disability/mobility allowance: Blue badge<br>Yes / selected vs No / unselected | · | ● | 1.59 | 1.68 | 1.78 | 1.89 | 2.59 | 2.26 | 1.98 |
| N39 · Pack years of smoking<br>per 1 behaviour SD | · | ● | 1.08 | 1.11 | 1.15 | 1.18 | 1.18 | 1.15 | 1.13 |
| death · IPAQ activity group<br>low vs high | ● | · | 1.51 | 1.26 | 1.06 | 0.89 | 1.22 | 1.25 | 1.28 |
| death · IPAQ activity group<br>moderate vs high | ● | · | 1.18 | 1.09 | 1.01 | 0.93 | 1.08 | 1.07 | 1.06 |
| death · Summed days activity<br>per 1 behaviour SD | ● | · | 0.86 | 0.93 | 1.00 | 1.07 | 0.94 | 0.93 | 0.92 |
| death · Summed minutes activity<br>per 1 behaviour SD | ● | · | 0.83 | 0.91 | 0.99 | 1.07 | 0.96 | 0.94 | 0.93 |
| death · At or above moderate/vigorous recommendation<br>No / unselected vs Yes / selected | ● | · | 1.34 | 1.17 | 1.02 | 0.89 | 1.10 | 1.13 | 1.15 |



**Supplementary Fig. S24. Behaviour–disease associations across SRH and HPG levels (continued, page 16 of 17).**

Rows show additional behavioural contrasts using the same models and colour scales. Numbers give hazard ratios; dots in S/H identify Bonferroni-significant parent interactions and × denotes an unavailable estimate.

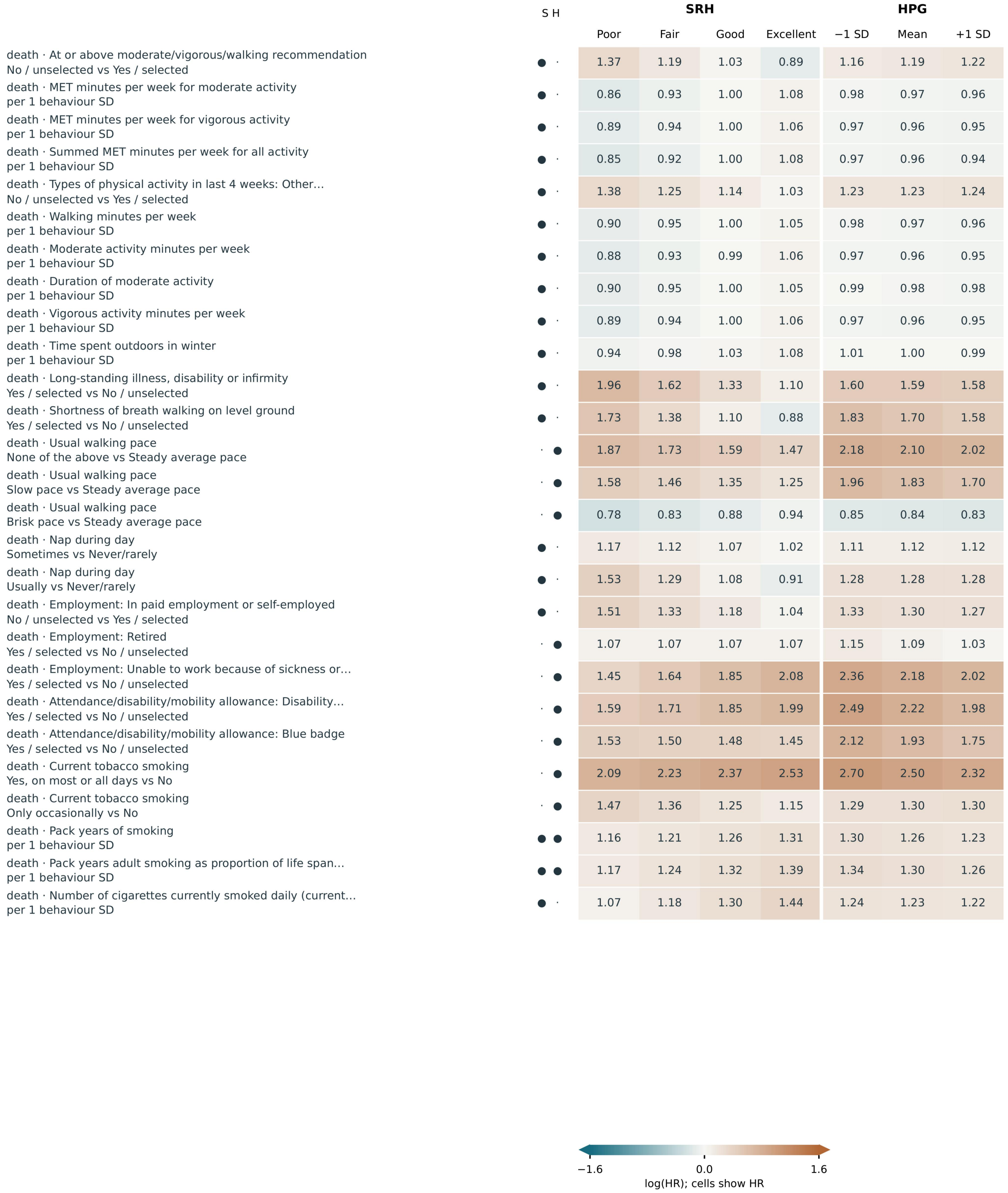

| | S | H | SRH | | | | HPG | | |
|---|---|---|---|---|---|---|---|---|---|
| | | | Poor | Fair | Good | Excellent | −1 SD | Mean | +1 SD |
| death · At or above moderate/vigorous/walking recommendation<br>No / unselected vs Yes / selected | ● | · | 1.37 | 1.19 | 1.03 | 0.89 | 1.16 | 1.19 | 1.22 |
| death · MET minutes per week for moderate activity<br>per 1 behaviour SD | ● | · | 0.86 | 0.93 | 1.00 | 1.08 | 0.98 | 0.97 | 0.96 |
| death · MET minutes per week for vigorous activity<br>per 1 behaviour SD | ● | · | 0.89 | 0.94 | 1.00 | 1.06 | 0.97 | 0.96 | 0.95 |
| death · Summed MET minutes per week for all activity<br>per 1 behaviour SD | ● | · | 0.85 | 0.92 | 1.00 | 1.08 | 0.97 | 0.96 | 0.94 |
| death · Types of physical activity in last 4 weeks: Other…<br>No / unselected vs Yes / selected | ● | · | 1.38 | 1.25 | 1.14 | 1.03 | 1.23 | 1.23 | 1.24 |
| death · Walking minutes per week<br>per 1 behaviour SD | ● | · | 0.90 | 0.95 | 1.00 | 1.05 | 0.98 | 0.97 | 0.96 |
| death · Moderate activity minutes per week<br>per 1 behaviour SD | ● | · | 0.88 | 0.93 | 0.99 | 1.06 | 0.97 | 0.96 | 0.95 |
| death · Duration of moderate activity<br>per 1 behaviour SD | ● | · | 0.90 | 0.95 | 1.00 | 1.05 | 0.99 | 0.98 | 0.98 |
| death · Vigorous activity minutes per week<br>per 1 behaviour SD | ● | · | 0.89 | 0.94 | 1.00 | 1.06 | 0.97 | 0.96 | 0.95 |
| death · Time spent outdoors in winter<br>per 1 behaviour SD | ● | · | 0.94 | 0.98 | 1.03 | 1.08 | 1.01 | 1.00 | 0.99 |
| death · Long-standing illness, disability or infirmity<br>Yes / selected vs No / unselected | ● | · | 1.96 | 1.62 | 1.33 | 1.10 | 1.60 | 1.59 | 1.58 |
| death · Shortness of breath walking on level ground<br>Yes / selected vs No / unselected | ● | · | 1.73 | 1.38 | 1.10 | 0.88 | 1.83 | 1.70 | 1.58 |
| death · Usual walking pace<br>None of the above vs Steady average pace | · | ● | 1.87 | 1.73 | 1.59 | 1.47 | 2.18 | 2.10 | 2.02 |
| death · Usual walking pace<br>Slow pace vs Steady average pace | · | ● | 1.58 | 1.46 | 1.35 | 1.25 | 1.96 | 1.83 | 1.70 |
| death · Usual walking pace<br>Brisk pace vs Steady average pace | · | ● | 0.78 | 0.83 | 0.88 | 0.94 | 0.85 | 0.84 | 0.83 |
| death · Nap during day<br>Sometimes vs Never/rarely | ● | · | 1.17 | 1.12 | 1.07 | 1.02 | 1.11 | 1.12 | 1.12 |
| death · Nap during day<br>Usually vs Never/rarely | ● | · | 1.53 | 1.29 | 1.08 | 0.91 | 1.28 | 1.28 | 1.28 |
| death · Employment: In paid employment or self-employed<br>No / unselected vs Yes / selected | ● | · | 1.51 | 1.33 | 1.18 | 1.04 | 1.33 | 1.30 | 1.27 |
| death · Employment: Retired<br>Yes / selected vs No / unselected | · | ● | 1.07 | 1.07 | 1.07 | 1.07 | 1.15 | 1.09 | 1.03 |
| death · Employment: Unable to work because of sickness or…<br>Yes / selected vs No / unselected | · | ● | 1.45 | 1.64 | 1.85 | 2.08 | 2.36 | 2.18 | 2.02 |
| death · Attendance/disability/mobility allowance: Disability…<br>Yes / selected vs No / unselected | · | ● | 1.59 | 1.71 | 1.85 | 1.99 | 2.49 | 2.22 | 1.98 |
| death · Attendance/disability/mobility allowance: Blue badge<br>Yes / selected vs No / unselected | · | ● | 1.53 | 1.50 | 1.48 | 1.45 | 2.12 | 1.93 | 1.75 |
| death · Current tobacco smoking<br>Yes, on most or all days vs No | · | ● | 2.09 | 2.23 | 2.37 | 2.53 | 2.70 | 2.50 | 2.32 |
| death · Current tobacco smoking<br>Only occasionally vs No | · | ● | 1.47 | 1.36 | 1.25 | 1.15 | 1.29 | 1.30 | 1.30 |
| death · Pack years of smoking<br>per 1 behaviour SD | ● | ● | 1.16 | 1.21 | 1.26 | 1.31 | 1.30 | 1.26 | 1.23 |
| death · Pack years adult smoking as proportion of life span…<br>per 1 behaviour SD | ● | ● | 1.17 | 1.24 | 1.32 | 1.39 | 1.34 | 1.30 | 1.26 |
| death · Number of cigarettes currently smoked daily (current…<br>per 1 behaviour SD | ● | · | 1.07 | 1.18 | 1.30 | 1.44 | 1.24 | 1.23 | 1.22 |



**Supplementary Fig. S24. Behaviour–disease associations across SRH and HPG levels (continued, page 17 of 17).**
Rows show additional behavioural contrasts using the same models and colour scales. Numbers give hazard ratios; dots in S/H identify Bonferroni-significant parent interactions and × denotes an unavailable estimate.

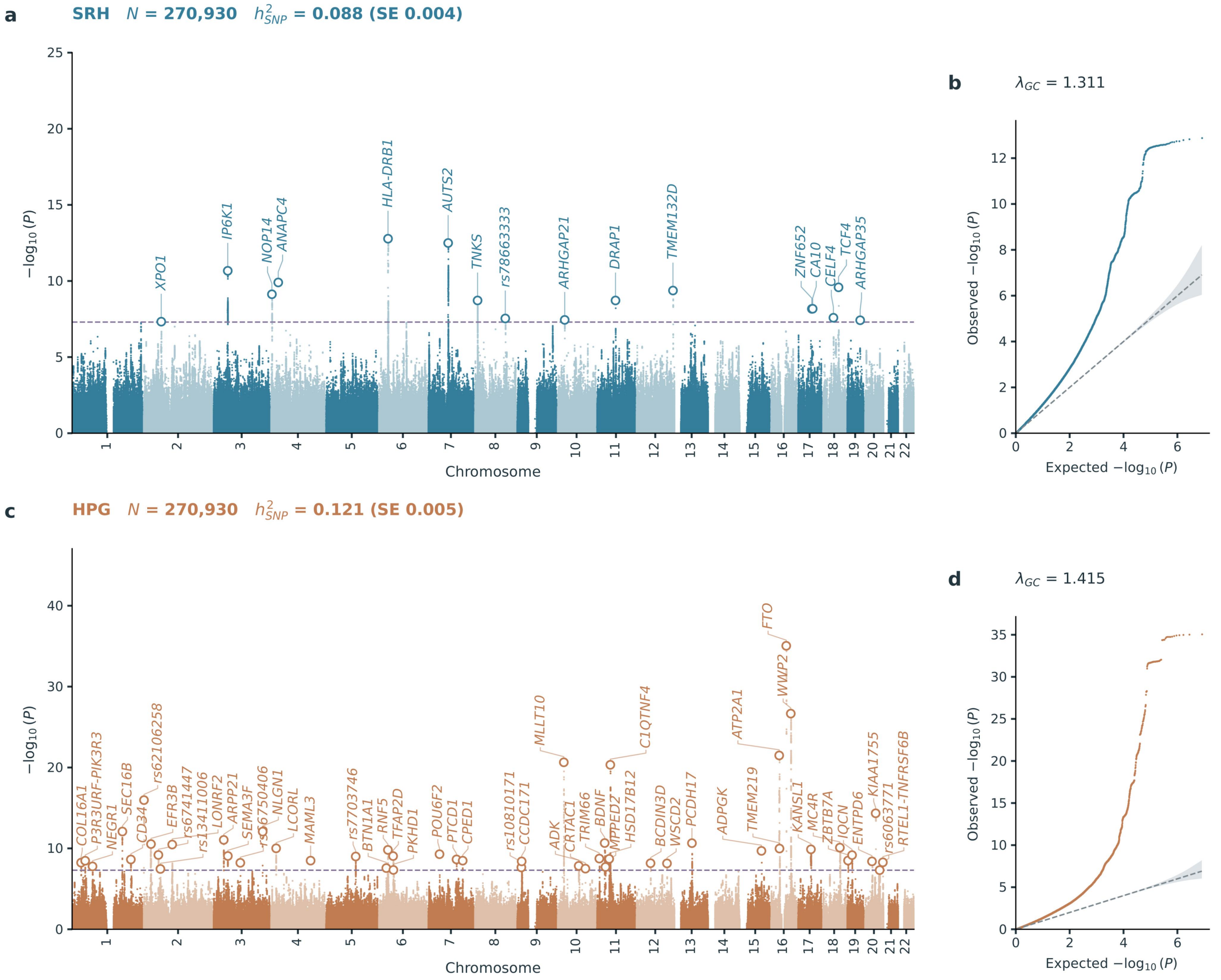


**Supplementary Fig. S25. Genetic associations of SRH and HPG.**
**a,c**, Manhattan plots for SRH and HPG across 4,043,097 variants in 270,930 participants. Dashed lines mark $P = 5 \times 10^{-8}$; open circles mark representative lead variants for 16 SRH and 50 HPG genomic risk loci. Labels indicate the nearest FUMA-mapped protein-coding gene or the lead rsID. **b,d**, Quantile–quantile plots; dashed diagonals show the null expectation and grey bands pointwise 95% intervals. $h^2_{SNP}$ and SE are LDSC estimates; $\lambda_{GC}$ denotes genomic inflation.

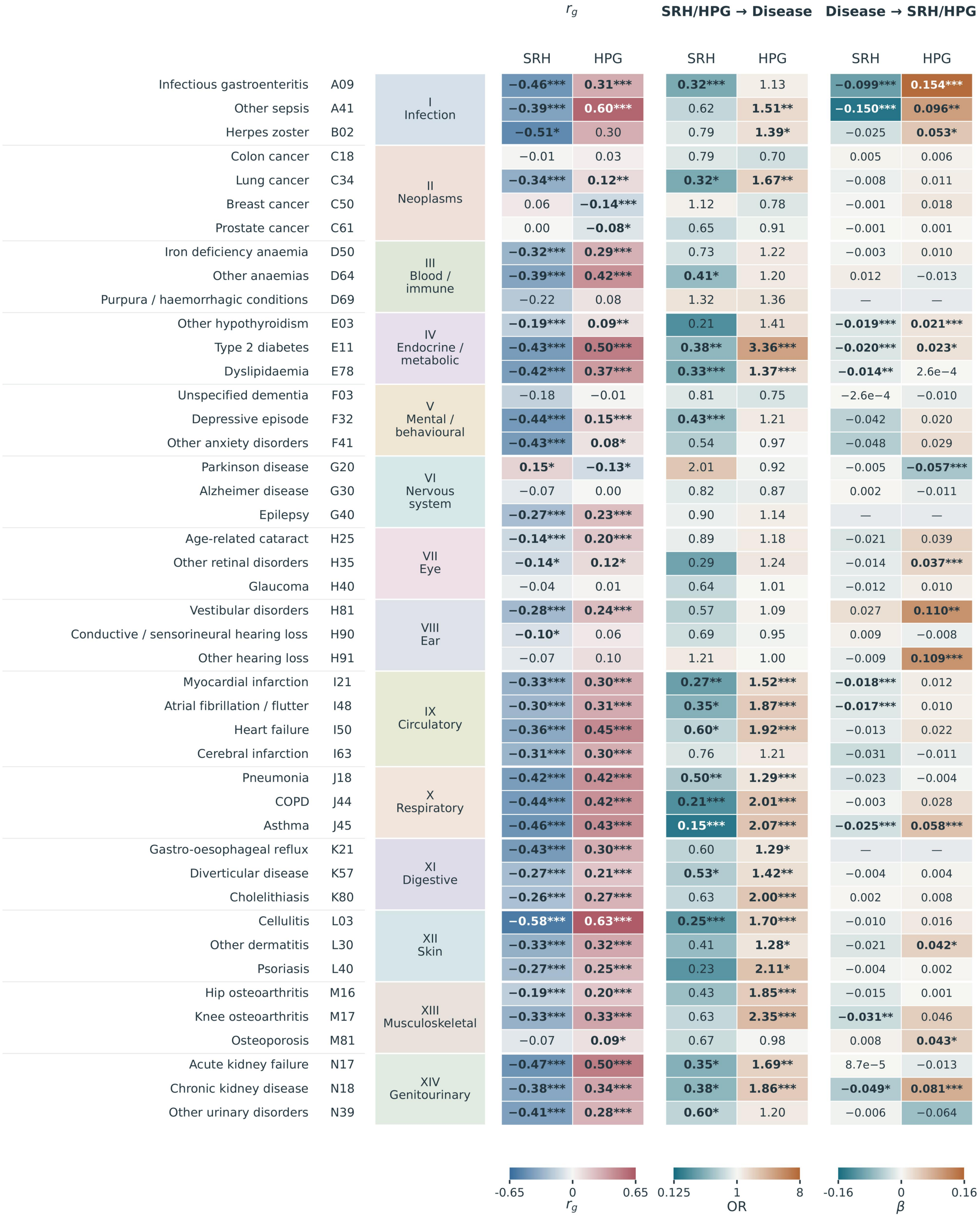



| | | | $r_g$ | | SRH/HPG → Disease | | Disease → SRH/HPG | |
|---|---|---|---|---|---|---|---|---|
| | | | SRH | HPG | SRH | HPG | SRH | HPG |
| Infectious gastroenteritis | A09 | I Infection | −0.46*** | 0.31*** | 0.32*** | 1.13 | −0.099*** | 0.154*** |
| Other sepsis | A41 | | −0.39*** | 0.60*** | 0.62 | 1.51** | −0.150*** | 0.096** |
| Herpes zoster | B02 | | −0.51* | 0.30 | 0.79 | 1.39* | −0.025 | 0.053* |
| Colon cancer | C18 | II Neoplasms | −0.01 | 0.03 | 0.79 | 0.70 | 0.005 | 0.006 |
| Lung cancer | C34 | | −0.34*** | 0.12** | 0.32* | 1.67** | −0.008 | 0.011 |
| Breast cancer | C50 | | 0.06 | −0.14*** | 1.12 | 0.78 | −0.001 | 0.018 |
| Prostate cancer | C61 | | 0.00 | −0.08* | 0.65 | 0.91 | −0.001 | 0.001 |
| Iron deficiency anaemia | D50 | III Blood / immune | −0.32*** | 0.29*** | 0.73 | 1.22 | −0.003 | 0.010 |
| Other anaemias | D64 | | −0.39*** | 0.42*** | 0.41* | 1.20 | 0.012 | −0.013 |
| Purpura / haemorrhagic conditions | D69 | | −0.22 | 0.08 | 1.32 | 1.36 | — | — |
| Other hypothyroidism | E03 | IV Endocrine / metabolic | −0.19*** | 0.09** | 0.21 | 1.41 | −0.019*** | 0.021*** |
| Type 2 diabetes | E11 | | −0.43*** | 0.50*** | 0.38** | 3.36*** | −0.020*** | 0.023* |
| Dyslipidaemia | E78 | | −0.42*** | 0.37*** | 0.33*** | 1.37*** | −0.014** | 2.6e−4 |
| Unspecified dementia | F03 | V Mental / behavioural | −0.18 | −0.01 | 0.81 | 0.75 | −2.6e−4 | −0.010 |
| Depressive episode | F32 | | −0.44*** | 0.15*** | 0.43*** | 1.21 | −0.042 | 0.020 |
| Other anxiety disorders | F41 | | −0.43*** | 0.08* | 0.54 | 0.97 | −0.048 | 0.029 |
| Parkinson disease | G20 | VI Nervous system | 0.15* | −0.13* | 2.01 | 0.92 | −0.005 | −0.057*** |
| Alzheimer disease | G30 | | −0.07 | 0.00 | 0.82 | 0.87 | 0.002 | −0.011 |
| Epilepsy | G40 | | −0.27*** | 0.23*** | 0.90 | 1.14 | — | — |
| Age-related cataract | H25 | VII Eye | −0.14*** | 0.20*** | 0.89 | 1.18 | −0.021 | 0.039 |
| Other retinal disorders | H35 | | −0.14* | 0.12* | 0.29 | 1.24 | −0.014 | 0.037*** |
| Glaucoma | H40 | | −0.04 | 0.01 | 0.64 | 1.01 | −0.012 | 0.010 |
| Vestibular disorders | H81 | VIII Ear | −0.28*** | 0.24*** | 0.57 | 1.09 | 0.027 | 0.110** |
| Conductive / sensorineural hearing loss | H90 | | −0.10* | 0.06 | 0.69 | 0.95 | 0.009 | −0.008 |
| Other hearing loss | H91 | | −0.07 | 0.10 | 1.21 | 1.00 | −0.009 | 0.109*** |
| Myocardial infarction | I21 | IX Circulatory | −0.33*** | 0.30*** | 0.27** | 1.52*** | −0.018*** | 0.012 |
| Atrial fibrillation / flutter | I48 | | −0.30*** | 0.31*** | 0.35* | 1.87*** | −0.017*** | 0.010 |
| Heart failure | I50 | | −0.36*** | 0.45*** | 0.60* | 1.92*** | −0.013 | 0.022 |
| Cerebral infarction | I63 | | −0.31*** | 0.30*** | 0.76 | 1.21 | −0.031 | −0.011 |
| Pneumonia | J18 | X Respiratory | −0.42*** | 0.42*** | 0.50** | 1.29*** | −0.023 | −0.004 |
| COPD | J44 | | −0.44*** | 0.42*** | 0.21*** | 2.01*** | −0.003 | 0.028 |
| Asthma | J45 | | −0.46*** | 0.43*** | 0.15*** | 2.07*** | −0.025*** | 0.058*** |
| Gastro-oesophageal reflux | K21 | XI Digestive | −0.43*** | 0.30*** | 0.60 | 1.29* | — | — |
| Diverticular disease | K57 | | −0.27*** | 0.21*** | 0.53* | 1.42** | −0.004 | 0.004 |
| Cholelithiasis | K80 | | −0.26*** | 0.27*** | 0.63 | 2.00*** | 0.002 | 0.008 |
| Cellulitis | L03 | XII Skin | −0.58*** | 0.63*** | 0.25*** | 1.70*** | −0.010 | 0.016 |
| Other dermatitis | L30 | | −0.33*** | 0.32*** | 0.41 | 1.28* | −0.021 | 0.042* |
| Psoriasis | L40 | | −0.27*** | 0.25*** | 0.23 | 2.11* | −0.004 | 0.002 |
| Hip osteoarthritis | M16 | XIII Musculoskeletal | −0.19*** | 0.20*** | 0.43 | 1.85*** | −0.015 | 0.001 |
| Knee osteoarthritis | M17 | | −0.33*** | 0.33*** | 0.63 | 2.35*** | −0.031** | 0.046 |
| Osteoporosis | M81 | | −0.07 | 0.09* | 0.67 | 0.98 | 0.008 | 0.043* |
| Acute kidney failure | N17 | XIV Genitourinary | −0.47*** | 0.50*** | 0.35* | 1.69** | 8.7e−5 | −0.013 |
| Chronic kidney disease | N18 | | −0.38*** | 0.34*** | 0.38* | 1.86*** | −0.049* | 0.081*** |
| Other urinary disorders | N39 | | −0.41*** | 0.28*** | 0.60* | 1.20 | −0.006 | −0.064 |

**Supplementary Fig. S26. Genetic correlations and bidirectional Mendelian randomization.**
Columns show $r_g$, forward MR odds ratios per SRH category or full-cohort HPG SD, and reverse MR changes in SRH categories or HPG SD per doubling of genetically predicted disease odds. Primary MR uses inverse-variance weighting for at least two instruments or a Wald ratio for one. The three analyses have separate colour scales, with $\log_2(\mathrm{OR})$ for forward MR. Asterisks indicate *$P_{\mathrm{adj}} < 0.05$, **$P_{\mathrm{adj}} < 0.01$ and ***$P_{\mathrm{adj}} < 0.001$, corrected across 88 genetic correlations or 176 planned MR hypotheses. Grey cells with dashes mark reverse analyses without eligible instruments. Endpoint mappings, estimates and sensitivity analyses are in Supplementary Tables 38−41.
